# Social isolation and loneliness are linked to metabolomic ageing and cardiometabolic risk

**DOI:** 10.64898/2026.12.07.26369866

**Authors:** Julian Mutz, Lachlan Gilchrist, Daisy Fancourt

**Affiliations:** Social, Genetic and Developmental Psychiatry Centre, Institute of Psychiatry, Psychology & Neuroscience, King’s College London, London, United Kingdom; Centre for Preventive Neurology, Wolfson Institute of Population Health, Queen Mary’s University of London, London, United Kingdom; Department of Behavioural Science and Health, University College London, London, United Kingdom

**Keywords:** social isolation, loneliness, metabolomics, biological age, cardiometabolic

## Abstract

**Background:** Social isolation and loneliness are associated with increased cardiometabolic risk, yet the underlying metabolic pathways remain understudied. We examined whether social isolation, loneliness and their combination are associated with metabolomic ageing and incident cardiometabolic outcomes. We then used Mendelian randomisation (MR) to evaluate causality and potential mediation.

**Methods:** The UK Biobank is a community-based observational study of middle-aged and older adults. We examined cross-sectional associations of isolation and loneliness with two metabolomic ageing measures: MileAge delta and the Metabolomic Mortality Profile Score (MMPS). Prospective associations of isolation, loneliness and both metabolomic scores with incident cardiometabolic outcomes were estimated using Cox proportional hazards models. Two-sample MR was applied using genome-wide association study data from UK Biobank, FinnGen and the Million Veteran Program.

**Results:** In up to 238,215 participants (mean age 57.1 years; 54.1% female; median follow-up 13.7 years), isolation and loneliness were each associated with advanced metabolomic ageing, with dose-response patterns. The strongest associations were observed amongst those who were both isolated and lonely. Isolation, loneliness and both metabolomic scores were prospectively associated with elevated hazards of all cardiometabolic outcomes. MR suggested causal effects of isolation and loneliness on several cardiometabolic outcomes, including coronary atherosclerosis, type 2 diabetes and, for loneliness, unstable angina and myocardial infarction. MR also supported effects of both metabolomic scores on several cardiometabolic outcomes. In two-step MR, the estimated proportion of the effects of isolation and loneliness mediated by the MMPS was 5-11%, although not statistically significant.

**Conclusions:** Social isolation and loneliness are linked to advanced metabolomic ageing and elevated cardiometabolic risk, with MR suggesting causal effects on cardiometabolic outcomes. Metabolomic ageing strongly predicts these outcomes but may explain only a small part of the effects of isolation and loneliness.

## Introduction

Few aspects of our lives shape our health as much as our relationships with others. Social isolation (the objective absence of contact with other people) and loneliness (the perceived sense that others are not available to fulfil our personal needs) both predict poor health outcomes, including cardiometabolic diseases. Although related, the two can occur independently. Meta-analyses demonstrate longitudinal associations of isolation and loneliness with increased risk of incident coronary heart disease, cardiovascular disease (CVD), stroke, type 2 diabetes, cardiometabolic multimorbidity and CVD-specific mortality (Albasheer et al., 2024; Ezzatvar, Caballero, Duclos-Bastias, Yáñez-Sepúlveda, & García-Hermoso, 2025; Liang et al., 2024; Valtorta, Kanaan, Gilbody, Ronzi, & Hanratty, 2016; Wang, Pan, Cai, Li, & Luo, 2025; Xiao et al., 2024), with isolation additionally linked to hypertension (Xiao et al., 2024). Mendelian randomisation studies suggest at least some of these effects, such as those on type 2 diabetes and coronary heart disease, are causal (Song et al., 2023; Yang et al., 2025), yet the biological pathways through which isolation and loneliness affect cardiometabolic risk remain incompletely understood.

Numerous theories provide explanations for why isolation and loneliness affect cardiometabolic health (Holt-Lunstad & Smith, 2016). When humans find themselves socially isolated, they no longer feel safe and experience social stress and emotional symptoms of isolation (i.e., loneliness), resulting in a hypervigilant psychophysiological stress response (Hawkley & Cacioppo, 2010). This can include elevated vascular, hypothalamic-pituitary-adrenal (HPA) axis and immune responses, all of which have acute cardiometabolic effects (Cacioppo, Capitanio, & Cacioppo, 2014). When isolation occurs repeatedly or becomes chronic, individuals experience further biological effects that increase cardiometabolic burden. These include an overactive HPA axis resulting in receptor cells developing glucocorticoid resistance, increased susceptibility to inflammation, dysregulation of the autonomic nervous system’s ability to regulate cardiovascular activity, increased vascular resistance, maladaptive immunological responses and reduced repair and restorative processes (Freilich, 2023; Hawkley, Bosch, Engeland, Marucha, & Cacioppo, 2007; Xiong & Zhang, 2013). These psychobiological pathways are accompanied by maladaptive behavioural responses that further increase disease risk. For example, socially isolated individuals may lose the regulatory influence of social networks, and they are more likely to engage in adverse health behaviours, including substance use, less physical activity, poor diet, reduced adherence to health guidelines (e.g., poor medication adherence and fewer preventative behaviours such as attending health screenings) and fewer recuperative behaviours (e.g., leisure activities) (Freilich, 2023).

By comparison, less is known about how isolation and loneliness affect the metabolic pathways that underlie cardiometabolic diseases. Metabolomics, the profiling of small molecules produced by cellular processes, has emerged as a powerful tool in biomedical research (Würtz et al., 2017) because metabolites provide insights into an organism’s physiological state. They capture the effects of genetic, lifestyle and environmental exposures. Loneliness has been prospectively associated with poorer glycaemic control, indexed by higher HbA1c levels (Shiovitz-Ezra & Parag, 2019), and preliminary evidence indicates it is linked to adverse lipid and lipoprotein profiles, including elevated Apo-B, low-density lipoprotein concentration and larger triglyceride-rich lipoprotein particles (Reynolds et al., 2023). Complementary proteomic analyses have identified associations between isolation and proteins involved in energy metabolism, diabetes and cardiometabolic risk (Gong, Preminger, Steptoe, & Fancourt, 2025). In UK Biobank, proteins associated with isolation and loneliness were prospectively linked to cardiovascular disease and type 2 diabetes (Shen et al., 2025). However, most human evidence has so far relied on a few targeted biomarkers rather than broad metabolomic profiling, and mechanistic work remains mostly preclinical (Qaisiya et al., 2025), leaving a gap for large-scale metabolomics research.

Metabolomics research commonly takes one of two approaches: identifying individual metabolites associated with exposures or deriving and applying composite scores from metabolite data. Composite scores, such as metabolomic clocks, leverage multiple metabolites simultaneously to capture patterns that are not just signatures of exposures but predictive of future morbidity and mortality. In this study, we used two complementary scores: MileAge, a metabolomic clock trained on 168 plasma metabolites and chronological age, and the Metabolomic Mortality Profile Score (MMPS), a risk score trained on 325 plasma metabolomic biomarkers and all-cause mortality. Both are linked to increased mortality risk (Mutz, Iniesta, & Lewis, 2024; Zhang et al., 2024). The MMPS is broadly predictive of age-related diseases, including type 2 diabetes, hypertensive heart disease, fibrosis and cirrhosis of the liver and chronic kidney disease (Zhang et al., 2024). MileAge delta, the difference between metabolite-predicted and chronological age, is linked to dementia risk, especially vascular dementia (Mutz, Gilchrist, Pain, Proitsi, & Lewis, 2026), but has not yet been validated against cardiometabolic outcomes. Because the two scores capture partially distinct biological processes (deviation from normative metabolomic ageing versus mortality-linked metabolic dysregulation), using them together provides complementary insights into the metabolic pathways linking isolation and loneliness with cardiometabolic outcomes.

To examine these pathways, we combined observational analyses in the UK Biobank, which holds the largest metabolomics dataset globally (Julkunen et al., 2023), with Mendelian randomisation (MR), which uses genetic variants as instrumental variables to strengthen causal inference (Sanderson et al., 2022). First, we examined cross-sectional associations of isolation, loneliness and their combination with MileAge delta and the MMPS, including whether associations differed by sex and age. We then estimated prospective associations of isolation, loneliness and both metabolomic scores with thirteen incident cardiometabolic outcomes defined using health records and death registry data. Because poor health can itself lead to isolation and loneliness, and both are shaped by socioeconomic circumstances, observational associations may partly reflect reverse causation or confounding. We therefore conducted genome-wide association studies (GWAS) of isolation, loneliness, MileAge delta and the MMPS in the UK Biobank. Combining these with GWAS of cardiometabolic outcomes from FinnGen (Kurki et al., 2023) and the Million Veteran Program (Verma et al., 2024), we used two-sample MR to test whether these associations are causal. We also asked whether metabolomic ageing helps explain why isolation and loneliness are linked to cardiometabolic risk. Where effects of isolation or loneliness on cardiometabolic outcomes were supported, we used two-step MR to estimate the extent to which metabolomic ageing mediates these effects.

## Methods

### Study population

The UK Biobank recruited over 500,000 adults aged 37-73 years (Bycroft et al., 2018), registered with the UK National Health Service (NHS) and residing within 25 miles of one of 22 assessment centres. At the baseline assessment between 2006 and 2010, participants reported sociodemographic, behavioural and medical information, underwent physical examinations and gave blood and urine samples. Participants were genotyped using the UK BiLEVE Axiom or UK Biobank Axiom arrays. Hospital inpatient records are linked for most participants, with primary care records for approximately 230,000. Subsets of participants attended one or more follow-up assessments.

### Loneliness and social isolation

Participants provided data on psychosocial factors, including loneliness and social isolation. Loneliness was assessed using two questions: “Do you often feel lonely?” (“No” = 0 and “Yes” = 1) and “How often are you able to confide in someone close to you?” (“Almost daily” to “About once a month” = 0 and “Once every few months” to “Never or almost never” = 1). The sum score (range 0-2) was used to derive both a binary (0-1 = not lonely, 2 = lonely) and an ordinal (0 = not lonely, 1 = somewhat lonely, 2 = lonely) variable. Social isolation was assessed using three questions: “Including yourself, how many people are living together in your household?” (“Living alone” = 1), “How often do you visit friends or family or have them visit you?” (“Less than once a month” = 1) and “Which of the following [leisure/social activities] do you attend once a week or more often?” (“None of the above” = 1; the full list of activities is reported in Table S1). The sum score (range 0-3) was used to derive a binary (0-1 = not isolated, 2-3 = isolated) and an ordinal (0 = not isolated, 1 = somewhat isolated, 2 = isolated, 3 = very isolated) variable (Elovainio et al., 2017). Missing, “do not know” and “prefer not to answer” responses were handled following Mutz, Roscoe, and Lewis (2021), as detailed in the Supplementary Methods.

### NMR metabolomics

Metabolomic biomarkers were quantified using nuclear magnetic resonance (NMR) spectroscopy on non-fasting EDTA plasma samples collected at baseline. The Nightingale Health platform ascertains 249 biomarkers (168 in absolute concentrations and 81 derived ratios) using a standardised high-throughput protocol (Würtz et al., 2017). These biomarkers span multiple metabolic pathways, including lipoprotein lipids, circulating fatty acids and fatty acid compositions, as well as low-molecular-weight metabolites such as amino acids, ketone bodies and glycolysis metabolites. We used the second release of metabolomics data (July 2023), which included approximately 275,000 participants. Technical variation was removed using the ‘ukbnmr’ R package (algorithm v2) (Ritchie et al., 2023), which corrects for known sources of technical and batch-related variation, including spectrometer drift, plate effects and sample measurement order.

### Metabolomic ageing (MileAge) clock

In a prior study, we developed a metabolomic clock trained on chronological age using data on 168 metabolites in absolute concentrations from 225,212 UK Biobank participants (Mutz et al., 2024). The clock was developed using Cubist rule-based regression, an ensemble method that derives rules from decision trees and fits linear regression models within subsets of data defined by these rules, incorporating boosting and *k*-nearest neighbour-based adjustment of predictions (Kuhn & Johnson, 2013; Quinlan, 1992). Individual-level metabolite-predicted age (MileAge) values were aggregated from the ten test sets of the outer loop of the nested cross-validation to avoid overfitting. MileAge delta represents the age-bias-adjusted difference between metabolite-predicted age and chronological age, with positive values indicating an older biological ageing profile. Although the model was trained on chronological age, MileAge delta was validated against multiple health and ageing markers. Full details of model training and performance are provided in Mutz et al. (2024).

### Metabolomic mortality profile score

In a prior study, we developed a metabolomic mortality profile score using a Least Absolute Shrinkage and Selection Operator (LASSO) Cox proportional hazards model predicting all-cause mortality in UK Biobank participants (Zhang et al., 2024). Complementing the 249 biomarkers provided by the Nightingale Health platform, 76 additional lipid, cholesterol and fatty acid ratios were derived (Ritchie et al., 2023), yielding 325 biomarkers in total. The model was originally trained in English and Welsh participants (*N* = 234,553) and validated in participants from Scotland, as demographic and health characteristics vary between UK regions (McCartney et al., 2015). In this model, individual-level scores were derived as the linear combination of the 54 biomarkers with non-zero coefficients in the LASSO Cox model weighted by their log hazard ratios for mortality. Higher scores indicate an elevated mortality risk. To obtain scores for all UK Biobank participants, we re-fitted the model using nested cross-validation (10 outer folds, 5 inner folds; *N* = 247,425; deaths = 21,599). The 168 absolute-concentration biomarkers were log(*x* + 1) transformed prior to model fitting. The optimal regularisation parameter (λ) was selected via inner cross-validation, and out-of-fold risk scores were standardised within each outer fold prior to pooling to account for scale differences across folds. The overall C-index for all-cause mortality was 0.688 (95% CI 0.684-0.692), with consistent performance across folds (range: 0.676-0.696). Our re-fitted scores were highly correlated with the original scores in the Scottish validation subset (*N* = 14,189; deaths = 1,568; *r* = 0.997).

### Incident cardiometabolic outcomes

We examined thirteen incident cardiometabolic outcomes, defined using ICD-10 codes and grouped into six domains: metabolic drivers (type 2 diabetes [E11], obesity [E66] and disorders of lipoprotein metabolism and other lipidaemias [E78]); hepatic disease (fibrosis and cirrhosis of the liver [K74]); vascular risk factors (hypertension [I10]); coronary and myocardial outcomes (angina pectoris [I20], myocardial infarction [I21], coronary atherosclerosis [I25], ischaemic heart disease [I20-I25] and heart failure [I50]); cerebrovascular disease (cerebral atherosclerosis [I65-I67]); and end-organ complications (chronic kidney disease [N18] and renal failure [N17-N19]). First occurrence dates were ascertained from primary care, hospital inpatient, death registry and self-reported physician diagnosis data. ICD-10 codes were extracted from hospital and death records. ICD-9 codes from hospital records and Read v2 or CTV3 codes from primary care were extracted if they could be mapped to ICD-10. Administrative, procedure and medication CTV3 codes were not considered. Self-reported physician diagnosis data were mapped to ICD-10, with occurrence dates interpolated to mid-year. Composite outcomes were defined as the earliest recorded date across constituent codes. Placeholder and implausible dates were set to missing.

Cardiometabolic outcomes were not treated as mutually exclusive; participants could have multiple outcomes. Follow-up spanned from baseline to first occurrence, loss to follow-up, death or censoring. Region-specific censoring dates were 31 October 2022 (England), 31 August 2022 (Scotland) and 31 May 2022 (Wales).

### GWAS and Mendelian randomisation

To identify genetic instruments for Mendelian randomisation (MR) analyses, we performed GWAS of loneliness, social isolation, MileAge delta and the MMPS in UK Biobank participants of European ancestry using REGENIE (v3.4.1) (Mbatchou et al., 2021). Details of genotyping quality control, imputation, GWAS methods and post-GWAS diagnostics are provided in the Supplementary Methods. Participants included in the metabolomic ageing GWAS were excluded from the loneliness and isolation GWAS, so that these samples did not overlap. GWAS summary statistics for cardiometabolic outcomes, from samples that did not overlap with UK Biobank, were obtained from a meta-analysis of FinnGen (release 12) and the Million Veteran Program (Table S2). All GWAS summary statistics were harmonised and quality-controlled using the ‘MungeSumstats’ R package (Murphy, Schilder, & Skene, 2021). Correspondence between the GWAS summary statistics and the incident cardiometabolic outcomes is detailed in Table S3.

MR was performed using the ‘TwoSampleMR’ package in R (Hemani et al., 2018) to estimate the causal effects of loneliness and isolation on metabolomic ageing and of loneliness, isolation and metabolomic ageing on cardiometabolic outcomes. Given our hypothesis that loneliness and isolation affect metabolomic ageing and cardiometabolic outcomes, MR analyses were unidirectional. Where path c (loneliness or isolation → cardiometabolic outcomes) was at least nominally significant, two-step MR was additionally performed to estimate the proportion mediated, based on path a (loneliness or isolation → metabolomic ageing) and path b (metabolomic ageing → cardiometabolic outcomes). Causal effects were estimated using inverse variance weighted MR (IVW-MR) with multiplicative random effects as the primary method, with weighted median, weighted mode and MR-Egger as sensitivity analyses. Instruments were selected at *p* < 5×10^-8^ or, where fewer than five independent instruments were available at this threshold, at *p* < 5×10^-6^; instruments with *F*-statistics < 10 were excluded. For loneliness and social isolation, three independent instruments each reached *p* < 5×10^-8^, so the relaxed threshold was applied. Given the lower statistical power of the sensitivity estimators, we did not require them to reach statistical significance but regarded evidence as more robust where their estimates were directionally consistent with the IVW-MR estimate. Because the loneliness and isolation GWAS treated the ordinal scores as quantitative traits, MR estimates are per one-unit increase in the genetically predicted score (ranges 0-2 and 0-3, respectively). MileAge delta and the MMPS were analysed in years and standard deviation units, respectively, and effects on cardiometabolic outcomes are expressed as log-odds.

Two-sample MR rests on three core assumptions: that the genetic instruments are robustly associated with the exposure (relevance); that they are independent of confounders of the exposure-outcome relationship (independence); and that they affect the outcome only through the exposure (exclusion restriction) (Burgess et al., 2023). Variants in the *APOE* and *FADS1*/*FADS2* regions have well-established pleiotropic effects on lipid metabolism and cardiovascular risk, which may violate the exclusion restriction assumption. We therefore repeated the MR analyses of metabolomic ageing on cardiometabolic outcomes excluding instruments within approximately ±1 Mb of these loci. Full details of instrument selection, proxy single-nucleotide polymorphism (SNP) identification, harmonisation, diagnostics and mediation analyses are provided in the Supplementary Methods.

### Covariates

Potential confounders for the observational analyses were identified from prior studies and domain expertise. A directed acyclic graph (DAG) was used to visualise relationships between the exposure variables (loneliness and isolation), the dependent variables (MileAge delta, the MMPS and incident cardiometabolic outcomes) and potential confounders.

Covariates included chronological age (in years) and sex (male/female). Socioeconomic and demographic covariates were highest educational or professional qualification (college/university degree; A levels, AS levels, NVQ, HND, HNC or equivalent professional qualifications; GCSEs, O levels or CSEs; no qualifications), gross annual household income (< £18,000; £18,000-£30,999; £31,000-£51,999; £52,000-£100,000; > £100,000), ethnicity (White, Asian, Black, Chinese, Mixed-race or other) and neighbourhood deprivation assessed using the Townsend deprivation index (quintiles), a small-area measure of socioeconomic status. Details on the corresponding UK Biobank data fields are provided in Mutz et al. (2021). Body fat percentage (measurement range 1-75%) was estimated by bioelectrical impedance analysis using a Tanita BC-418 MA body composition analyser and included as an additional covariate in sensitivity analyses because it may lie on the causal pathway.

### Exclusion criteria

Participants with missing loneliness or isolation data or who responded “do not know” or “prefer not to answer” were generally excluded (for details, see section on questionnaire items above), including those who had only data on isolation but not loneliness and vice versa. For categorical covariates, “do not know”, “prefer not to answer” and missing data were coded as a missing level. Individuals with missing data for continuous covariates (i.e., body fat percentage) were excluded. For the analysis of MileAge delta, we applied the following additional exclusions as per the original study (Mutz et al., 2024): women who were pregnant or uncertain of pregnancy at baseline, as metabolite profiles differ during pregnancy; individuals with discordant genetic and self-reported sex; and those with missing metabolite data or outlier metabolite values (defined as values more than 4× the interquartile range above or below the median). For the MMPS, participants were excluded if they had missing biomarker data or non-finite biomarker values, or missing follow-up time or all-cause mortality status. Participants with a given cardiometabolic condition at baseline were excluded from the analysis of that outcome.

### Statistical analyses

Data processing, statistical analyses and visualisations were performed in R (version 4.5.1), unless otherwise specified. Sample characteristics were summarised using means and standard deviations or counts and percentages.

Cross-sectional associations of loneliness and isolation with MileAge delta and the MMPS were estimated using ordinary least squares regression. MileAge delta was standardised to a mean of zero and standard deviation of one prior to these analyses, so that estimates are comparable with those for the MMPS, which was standardised during its derivation. We fitted a minimally adjusted model including chronological age and sex (Model 1), a model additionally adjusted for ethnicity, education, income and Townsend deprivation index quintiles (Model 2) and a sensitivity analysis with additional adjustment for body fat percentage (Model 3). We first examined loneliness and social isolation individually as binary exposures and subsequently tested their cross-classification (four groups: neither lonely nor isolated; lonely only; isolated only; both lonely and isolated). We further examined loneliness and social isolation as ordered categorical exposures, entering each level as an indicator variable relative to the lowest (reference) category. To assess whether associations of loneliness and isolation with metabolomic ageing were modified by sex or age, we stratified analyses by sex and by age at baseline (< 65 and ≥ 65 years, based on retirement age). We also tested interactions with sex and age (categorical and continuous) by adding cross-product terms.

Prospective associations of loneliness, isolation, MileAge delta and the MMPS with incident cardiometabolic outcomes were estimated using Cox proportional hazards models, with time since baseline (in days) as the underlying time axis and the same three covariate models as described above. Both MileAge delta and the MMPS were standardised to a mean of zero and standard deviation of one, so that hazard ratios reflect the risk per one standard deviation increase (one standard deviation of MileAge delta corresponds to approximately 3.8 years). Proportional hazards assumptions were assessed using Schoenfeld residuals, with global and exposure-specific tests examined for each outcome. Where there was evidence of non-proportionality (exposure-specific *p* < 0.1), we performed sensitivity analyses allowing time-varying effects. These included an interaction between the exposure and centred log-transformed follow-up time, implemented by splitting follow-up into one-year intervals, with log time centred at the mean log time of events. Hazard ratios were derived at 2, 5 and 10 years of follow-up and were used to assess robustness rather than to redefine the primary estimates. We also calculated incidence rates per 1,000 person-years for each outcome, with 95% confidence intervals based on the Poisson distribution.

*P*-values were adjusted for multiple testing using the Benjamini-Hochberg correction method (two-tailed tests; false discovery rate of 5%), applied within analysis families (as specified in each table). For the MR analyses, correction was applied to the primary IVW-MR estimates. Estimates with unadjusted *p* < 0.05 that did not survive correction are described as nominally significant. Heterogeneity and pleiotropy diagnostics are reported without correction.

## Results

### Sample characteristics

The analytical sample for MileAge delta comprised 217,240 participants with a mean age of 56.95 years (SD = 8.10) and 54.1% female (Figure S1; Table 1). Amongst these participants, 188,394 (86.7%) were neither lonely nor socially isolated, 10,240 (4.7%) were lonely, 15,748 (7.2%) isolated and 2,858 (1.3%) both lonely and isolated. The sample for the MMPS comprised 238,215 participants (Figure S2), with similar characteristics (Table 2).

**Table 1.** MileAge delta analytical sample characteristics.

|  | Stratified sample |  |  |  |  |
|  | Neither<br>(*N*=188,394) | Lonely<br>(*N*=10,240) | Isolated<br>(*N*=15,748) | Both<br>(*N*=2,858) | Full sample<br>(*N*=217,240) |
|---|---|---|---|---|---|
| MileAge delta, mean (SD) | -0.05 (3.75) | 0.18 (3.81) | 0.23 (3.89) | 0.44 (3.87) | -0.01 (3.76) |
| Age, mean (SD) | 56.98 (8.12) | 56.28 (8.02) | 57.09 (7.84) | 56.79 (7.75) | 56.95 (8.10) |
| Sex |  |  |  |  |  |
| Female | 102363 (54.3%) | 5577 (54.5%) | 8322 (52.8%) | 1325 (46.4%) | 117587 (54.1%) |
| Male | 86031 (45.7%) | 4663 (45.5%) | 7426 (47.2%) | 1533 (53.6%) | 99653 (45.9%) |
| Ethnicity |  |  |  |  |  |
| White | 179761 (95.4%) | 9587 (93.6%) | 14764 (93.8%) | 2645 (92.5%) | 206757 (95.2%) |
| Mixed | 971 (0.5%) | 80 (0.8%) | 114 (0.7%) | 30 (1.0%) | 1195 (0.6%) |
| Black | 2313 (1.2%) | 227 (2.2%) | 307 (1.9%) | 66 (2.3%) | 2913 (1.3%) |
| Asian | 2949 (1.6%) | 201 (2.0%) | 258 (1.6%) | 45 (1.6%) | 3453 (1.6%) |
| Chinese | 483 (0.3%) | 15 (0.1%) | 72 (0.5%) | 11 (0.4%) | 581 (0.3%) |
| Other | 1382 (0.7%) | 90 (0.9%) | 163 (1.0%) | 44 (1.5%) | 1679 (0.8%) |
| Missing<sup>1</sup> | 535 (0.3%) | 40 (0.4%) | 70 (0.4%) | 17 (0.6%) | 662 (0.3%) |
| Highest qualification |  |  |  |  |  |
| None | 30099 (16.0%) | 2215 (21.6%) | 3529 (22.4%) | 811 (28.4%) | 36654 (16.9%) |
| O levels/GCSEs/CSEs | 51139 (27.1%) | 3123 (30.5%) | 3864 (24.5%) | 734 (25.7%) | 58860 (27.1%) |
| A levels/NVQ/HND/HNC<sup>2</sup> | 43611 (23.1%) | 2293 (22.4%) | 3433 (21.8%) | 575 (20.1%) | 49912 (23.0%) |
| Degree | 61917 (32.9%) | 2501 (24.4%) | 4765 (30.3%) | 694 (24.3%) | 69877 (32.2%) |
| Missing<sup>1</sup> | 1628 (0.9%) | 108 (1.1%) | 157 (1.0%) | 44 (1.5%) | 1937 (0.9%) |
| Household income<sup>3</sup> |  |  |  |  |  |
| Very low | 32069 (17.0%) | 2798 (27.3%) | 5594 (35.5%) | 1347 (47.1%) | 41808 (19.2%) |
| Low | 41793 (22.2%) | 2377 (23.2%) | 3504 (22.3%) | 606 (21.2%) | 48280 (22.2%) |
| Medium | 44125 (23.4%) | 2114 (20.6%) | 2709 (17.2%) | 346 (12.1%) | 49294 (22.7%) |
| High | 35043 (18.6%) | 1225 (12.0%) | 1655 (10.5%) | 152 (5.3%) | 38075 (17.5%) |
| Very high | 9032 (4.8%) | 237 (2.3%) | 354 (2.2%) | 25 (0.9%) | 9648 (4.4%) |
| Missing<sup>1</sup> | 26332 (14.0%) | 1489 (14.5%) | 1932 (12.3%) | 382 (13.4%) | 30135 (13.9%) |
| Loneliness |  |  |  |  |  |
| 0 (not lonely) | 141188 (74.9%) | 0 (0.0%) | 8998 (57.1%) | 0 (0.0%) | 150186 (69.1%) |
| 1 | 47206 (25.1%) | 0 (0.0%) | 6750 (42.9%) | 0 (0.0%) | 53956 (24.8%) |
| 2 | 0 (0.0%) | 10240 (100%) | 0 (0.0%) | 2858 (100%) | 13098 (6.0%) |
| Isolation |  |  |  |  |  |
| 0 (not isolated) | 112164 (59.5%) | 4392 (42.9%) | 0 (0.0%) | 0 (0.0%) | 116556 (53.7%) |
| 1 | 76230 (40.5%) | 5848 (57.1%) | 0 (0.0%) | 0 (0.0%) | 82078 (37.8%) |
| 2 | 0 (0.0%) | 0 (0.0%) | 14824 (94.1%) | 2495 (87.3%) | 17319 (8.0%) |
| 3 | 0 (0.0%) | 0 (0.0%) | 924 (5.9%) | 363 (12.7%) | 1287 (0.6%) |
| Townsend deprivation |  |  |  |  |  |
| Q1 | 41486 (22.0%) | 1788 (17.5%) | 2062 (13.1%) | 271 (9.5%) | 45607 (21.0%) |
| Q2 | 40608 (21.6%) | 1818 (17.8%) | 2447 (15.5%) | 373 (13.1%) | 45246 (20.8%) |
| Q3 | 38682 (20.5%) | 1938 (18.9%) | 2708 (17.2%) | 445 (15.6%) | 43773 (20.1%) |
| Q4 | 36180 (19.2%) | 2104 (20.5%) | 3455 (21.9%) | 608 (21.3%) | 42347 (19.5%) |
| Q5 | 31225 (16.6%) | 2570 (25.1%) | 5051 (32.1%) | 1155 (40.4%) | 40001 (18.4%) |
| Missing<sup>1</sup> | 213 (0.1%) | 22 (0.2%) | 25 (0.2%) | 6 (0.2%) | 266 (0.1%) |
| Body fat %, mean (SD) | 31.36 (8.45) | 32.17 (8.95) | 31.66 (9.01) | 31.52 (9.57) | 31.42 (8.54) |

*Note:* Numbers shown are counts and percentages unless indicated otherwise. SD = standard deviation. GCSEs = general certificate of secondary education; CSE = certificate of secondary education; NVQ = national vocational qualification; HND = higher national diploma; HNC = higher national certificate. <sup>1</sup> Missing data may also include “do not know” or “prefer not to answer”. <sup>2</sup> Also includes 'other professional qualifications'. <sup>3</sup> Annual household income groups: very low (<£18,000), low (£18,000–£30,999), middle (£31,000–£51,999), high (£52,000–£100,000) and very high (>£100,000).

**Table 2.** MMPS analytical sample characteristics.

|  | Stratified sample |  |  |  |  |
|  | Neither<br>(*N*=205,945) | Lonely<br>(*N*=11,302) | Isolated<br>(*N*=17,712) | Both<br>(*N*=3,256) | Full sample<br>(*N*=238,215) |
|---|---|---|---|---|---|
| MMPS, mean (SD) | -0.04 (0.97) | 0.14 (1.05) | 0.19 (1.08) | 0.39 (1.12) | -0.01 (0.99) |
| Age, mean (SD) | 57.09 (8.10) | 56.35 (8.01) | 57.22 (7.82) | 56.89 (7.76) | 57.06 (8.08) |
| Sex |  |  |  |  |  |
| Female | 111836 (54.3%) | 6118 (54.1%) | 9320 (52.6%) | 1488 (45.7%) | 128762 (54.1%) |
| Male | 94109 (45.7%) | 5184 (45.9%) | 8392 (47.4%) | 1768 (54.3%) | 109453 (45.9%) |
| Ethnicity |  |  |  |  |  |
| White | 196421 (95.4%) | 10575 (93.6%) | 16592 (93.7%) | 3019 (92.7%) | 226607 (95.1%) |
| Mixed | 1051 (0.5%) | 84 (0.7%) | 127 (0.7%) | 32 (1.0%) | 1294 (0.5%) |
| Black | 2528 (1.2%) | 249 (2.2%) | 346 (2.0%) | 72 (2.2%) | 3195 (1.3%) |
| Asian | 3302 (1.6%) | 230 (2.0%) | 292 (1.6%) | 53 (1.6%) | 3877 (1.6%) |
| Chinese | 538 (0.3%) | 19 (0.2%) | 84 (0.5%) | 12 (0.4%) | 653 (0.3%) |
| Other | 1522 (0.7%) | 98 (0.9%) | 188 (1.1%) | 47 (1.4%) | 1855 (0.8%) |
| Missing<sup>1</sup> | 583 (0.3%) | 47 (0.4%) | 83 (0.5%) | 21 (0.6%) | 734 (0.3%) |
| Highest qualification |  |  |  |  |  |
| None | 33432 (16.2%) | 2471 (21.9%) | 4033 (22.8%) | 969 (29.8%) | 40905 (17.2%) |
| O levels/GCSEs/CSEs | 55660 (27.0%) | 3437 (30.4%) | 4341 (24.5%) | 817 (25.1%) | 64255 (27.0%) |
| A levels/NVQ/HND/HNC<sup>2</sup> | 47600 (23.1%) | 2518 (22.3%) | 3835 (21.7%) | 645 (19.8%) | 54598 (22.9%) |
| Degree | 67468 (32.8%) | 2751 (24.3%) | 5327 (30.1%) | 777 (23.9%) | 76323 (32.0%) |
| Missing<sup>1</sup> | 1785 (0.9%) | 125 (1.1%) | 176 (1.0%) | 48 (1.5%) | 2134 (0.9%) |
| Household income<sup>3</sup> |  |  |  |  |  |
| Very low | 35579 (17.3%) | 3135 (27.7%) | 6397 (36.1%) | 1553 (47.7%) | 46664 (19.6%) |
| Low | 45725 (22.2%) | 2624 (23.2%) | 3933 (22.2%) | 689 (21.2%) | 52971 (22.2%) |
| Medium | 47919 (23.3%) | 2284 (20.2%) | 2958 (16.7%) | 394 (12.1%) | 53555 (22.5%) |
| High | 37939 (18.4%) | 1354 (12.0%) | 1817 (10.3%) | 162 (5.0%) | 41272 (17.3%) |
| Very high | 9804 (4.8%) | 253 (2.2%) | 402 (2.3%) | 25 (0.8%) | 10484 (4.4%) |
| Missing<sup>1</sup> | 28979 (14.1%) | 1652 (14.6%) | 2205 (12.4%) | 433 (13.3%) | 33269 (14.0%) |
| Loneliness |  |  |  |  |  |
| 0 (not lonely) | 154213 (74.9%) | 0 (0.0%) | 10040 (56.7%) | 0 (0.0%) | 164253 (69.0%) |
| 1 | 51732 (25.1%) | 0 (0.0%) | 7672 (43.3%) | 0 (0.0%) | 59404 (24.9%) |
| 2 | 0 (0.0%) | 11302 (100%) | 0 (0.0%) | 3256 (100%) | 14558 (6.1%) |
| Isolation |  |  |  |  |  |
| 0 (not isolated) | 122214 (59.3%) | 4801 (42.5%) | 0 (0.0%) | 0 (0.0%) | 127015 (53.3%) |
| 1 | 83731 (40.7%) | 6501 (57.5%) | 0 (0.0%) | 0 (0.0%) | 90232 (37.9%) |
| 2 | 0 (0.0%) | 0 (0.0%) | 16616 (93.8%) | 2829 (86.9%) | 19445 (8.2%) |
| 3 | 0 (0.0%) | 0 (0.0%) | 1096 (6.2%) | 427 (13.1%) | 1523 (0.6%) |
| Townsend deprivation |  |  |  |  |  |
| Q1 | 45061 (21.9%) | 1957 (17.3%) | 2277 (12.9%) | 308 (9.5%) | 49603 (20.8%) |
| Q2 | 44078 (21.4%) | 1978 (17.5%) | 2727 (15.4%) | 417 (12.8%) | 49200 (20.7%) |
| Q3 | 42139 (20.5%) | 2125 (18.8%) | 3014 (17.0%) | 498 (15.3%) | 47776 (20.1%) |
| Q4 | 39718 (19.3%) | 2304 (20.4%) | 3918 (22.1%) | 698 (21.4%) | 46638 (19.6%) |
| Q5 | 34720 (16.9%) | 2916 (25.8%) | 5747 (32.4%) | 1328 (40.8%) | 44711 (18.8%) |
| Missing<sup>1</sup> | 229 (0.1%) | 22 (0.2%) | 29 (0.2%) | 7 (0.2%) | 287 (0.1%) |
| Body fat %, mean (SD) | 31.38 (8.45) | 32.22 (8.95) | 31.66 (9.01) | 31.60 (9.52) | 31.44 (8.54) |

*Note:* Numbers shown are counts and percentages unless indicated otherwise. SD = standard deviation. GCSEs = general certificate of secondary education; CSE = certificate of secondary education; NVQ = national vocational qualification; HND = higher national diploma; HNC = higher national certificate. <sup>1</sup> Missing data may also include “do not know” or “prefer not to answer”. <sup>2</sup>Also includes 'other professional qualifications'. <sup>3</sup> Annual household income groups: very low (<£18,000), low (£18,000–£30,999), middle (£31,000–£51,999), high (£52,000–£100,000) and very high (>£100,000).

### Loneliness and isolation were associated with advanced metabolomic ageing

Being lonely was associated with a higher MileAge delta (β = 0.06, 95% CI 0.04-0.08, *p* < 0.001) and MMPS (β = 0.15, 95% CI 0.13-0.17, *p* < 0.001) (Figure 1). The ordinal definition suggested a dose-response pattern: being somewhat lonely and lonely were associated with β = 0.01 (95% CI 0.00-0.02, *p* = 0.018) and β = 0.06 (95% CI 0.04-0.08, *p* < 0.001) for MileAge delta, and with β = 0.05 (95% CI 0.05-0.06, *p* < 0.001) and β = 0.17 (95% CI 0.15-0.18, *p* < 0.001) for the MMPS (Figures S3 and S4; Tables 3 and 4). The association of being somewhat lonely with MileAge delta did not reach statistical significance after further adjustment for body fat percentage (*p* = 0.248).

**Figure 1.**
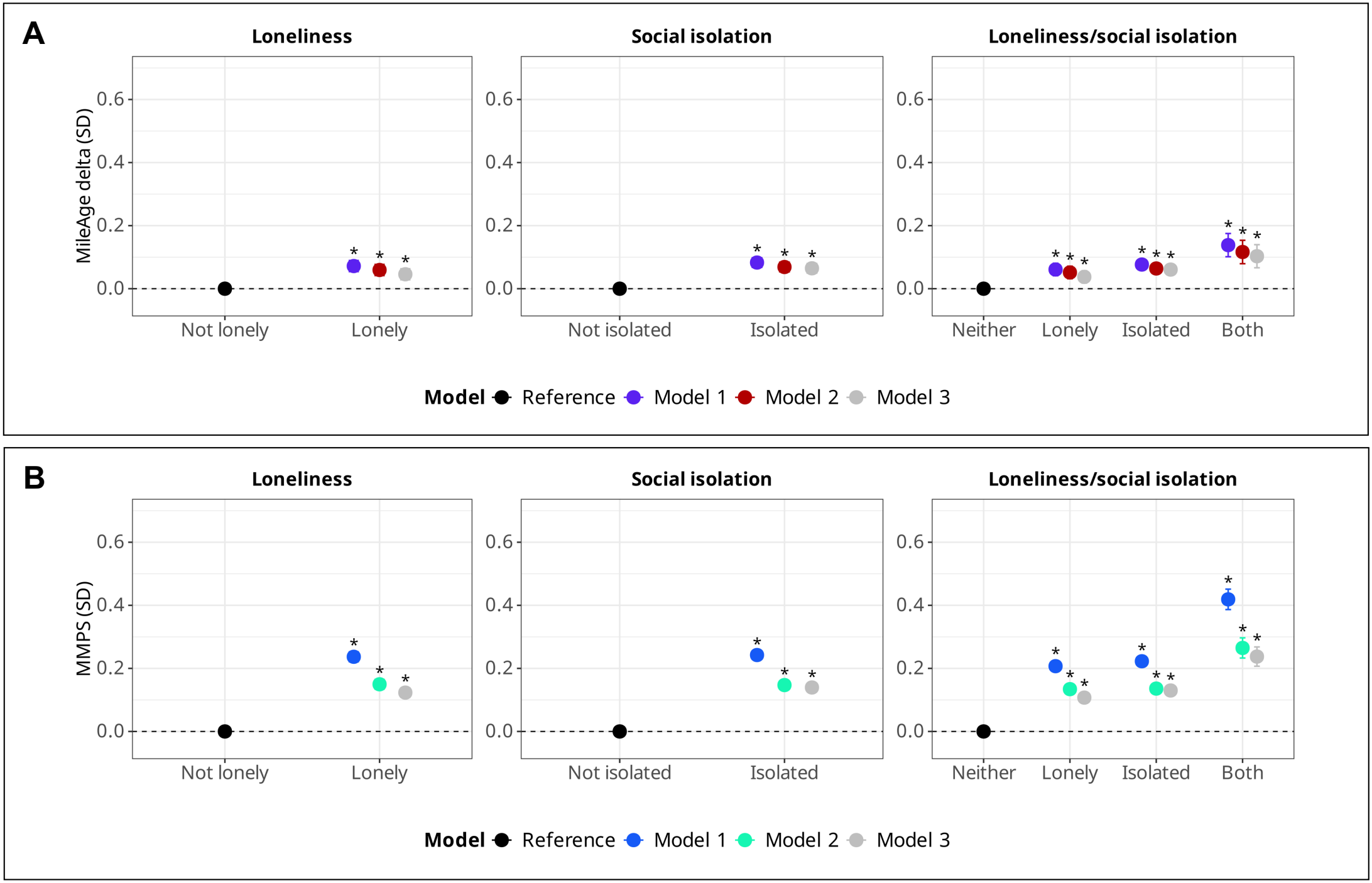
Metabolomic ageing, loneliness and social isolation. **(A)** Associations between MileAge delta and loneliness, social isolation and their cross-classification. **(B)** Associations between the MMPS and loneliness, social isolation and their cross-classification. **(A** and **B)** Estimates shown are ordinary least squares regression beta coefficients (in SD units) and 95% confidence intervals. MMPS = Metabolomic Mortality Profile Score; SD = standard deviation. Model 1–adjusted for chronological age and sex; Model 2–adjusted for chronological age, sex, ethnicity, highest educational/professional qualification, annual gross household income and Townsend deprivation index; Model 3–adjusted for chronological age, sex, ethnicity, highest educational/professional qualification, annual gross household income, Townsend deprivation index and body fat percentage. Associations with ordinal definitions of loneliness and social isolation are shown in Figures S3 and S4. Asterisks indicate statistically significant associations, after correcting *p*-values for multiple testing using the Benjamini-Hochberg procedure. Sample sizes are reported in Tables 1 and 2.

**Table 3.**
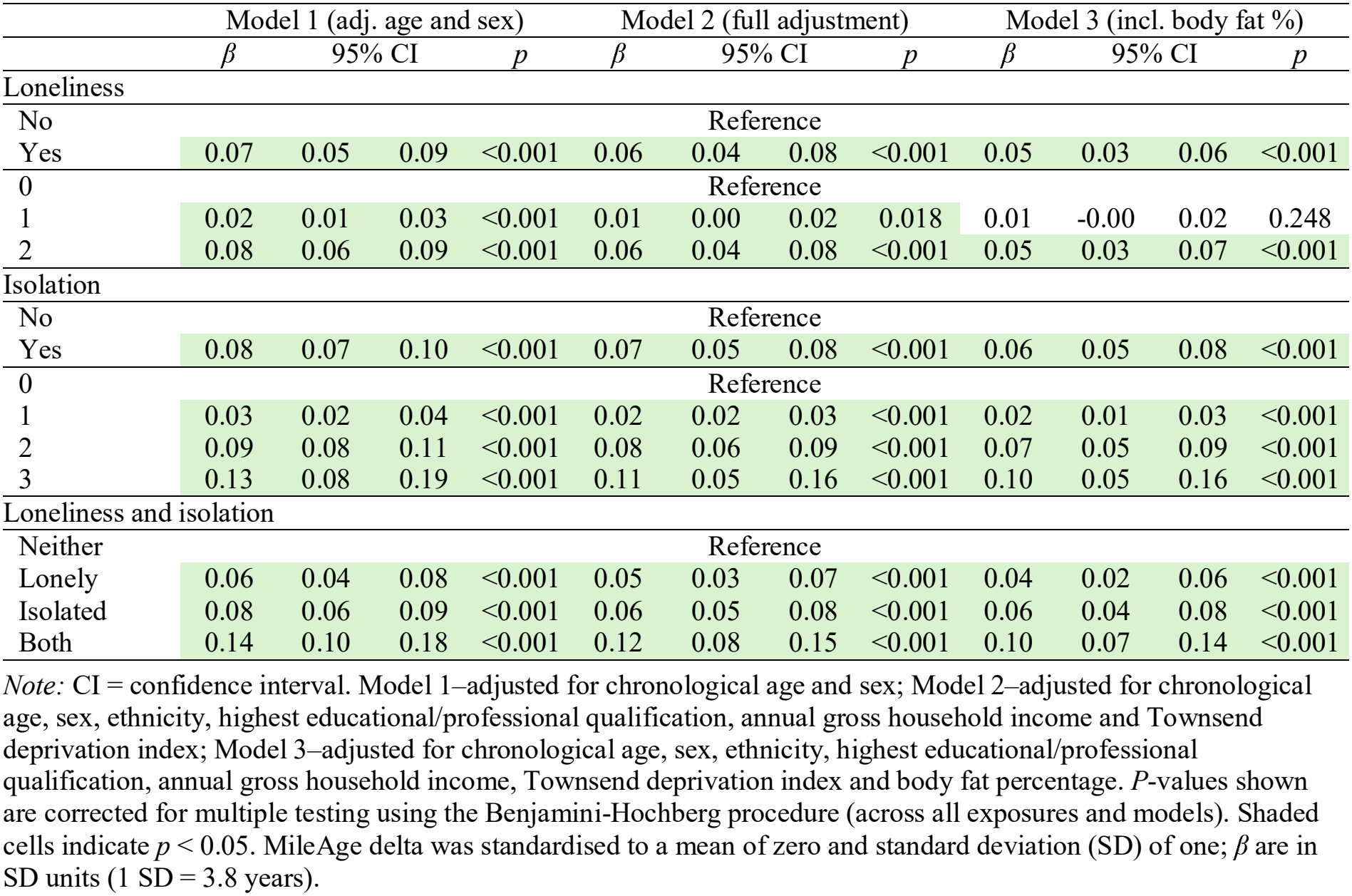
Associations of loneliness and isolation with MileAge delta.

|  | Model 1 (adj. age and sex) |  |  |  | Model 2 (full adjustment) |  |  |  | Model 3 (incl. body fat %) |  |  |  |
|  | *β* | 95% CI |  | *p* | *β* | 95% CI |  | *p* | *β* | 95% CI |  | *p* |
|---|---|---|---|---|---|---|---|---|---|---|---|---|
| Loneliness |  |  |  |  |  |  |  |  |  |  |  |  |
| No | Reference |  |  |  |  |  |  |  |  |  |  |  |
| Yes | 0.07 | 0.05 | 0.09 | <0.001 | 0.06 | 0.04 | 0.08 | <0.001 | 0.05 | 0.03 | 0.06 | <0.001 |
| 0 | Reference |  |  |  |  |  |  |  |  |  |  |  |
| 1 | 0.02 | 0.01 | 0.03 | <0.001 | 0.01 | 0.00 | 0.02 | 0.018 | 0.01 | -0.00 | 0.02 | 0.248 |
| 2 | 0.08 | 0.06 | 0.09 | <0.001 | 0.06 | 0.04 | 0.08 | <0.001 | 0.05 | 0.03 | 0.07 | <0.001 |
| Isolation |  |  |  |  |  |  |  |  |  |  |  |  |
| No | Reference |  |  |  |  |  |  |  |  |  |  |  |
| Yes | 0.08 | 0.07 | 0.10 | <0.001 | 0.07 | 0.05 | 0.08 | <0.001 | 0.06 | 0.05 | 0.08 | <0.001 |
| 0 | Reference |  |  |  |  |  |  |  |  |  |  |  |
| 1 | 0.03 | 0.02 | 0.04 | <0.001 | 0.02 | 0.02 | 0.03 | <0.001 | 0.02 | 0.01 | 0.03 | <0.001 |
| 2 | 0.09 | 0.08 | 0.11 | <0.001 | 0.08 | 0.06 | 0.09 | <0.001 | 0.07 | 0.05 | 0.09 | <0.001 |
| 3 | 0.13 | 0.08 | 0.19 | <0.001 | 0.11 | 0.05 | 0.16 | <0.001 | 0.10 | 0.05 | 0.16 | <0.001 |
| Loneliness and isolation |  |  |  |  |  |  |  |  |  |  |  |  |
| Neither | Reference |  |  |  |  |  |  |  |  |  |  |  |
| Lonely | 0.06 | 0.04 | 0.08 | <0.001 | 0.05 | 0.03 | 0.07 | <0.001 | 0.04 | 0.02 | 0.06 | <0.001 |
| Isolated | 0.08 | 0.06 | 0.09 | <0.001 | 0.06 | 0.05 | 0.08 | <0.001 | 0.06 | 0.04 | 0.08 | <0.001 |
| Both | 0.14 | 0.10 | 0.18 | <0.001 | 0.12 | 0.08 | 0.15 | <0.001 | 0.10 | 0.07 | 0.14 | <0.001 |

*Note:* CI = confidence interval. Model 1–adjusted for chronological age and sex; Model 2–adjusted for chronological age, sex, ethnicity, highest educational/professional qualification, annual gross household income and Townsend deprivation index; Model 3–adjusted for chronological age, sex, ethnicity, highest educational/professional qualification, annual gross household income, Townsend deprivation index and body fat percentage. *P*-values shown are corrected for multiple testing using the Benjamini-Hochberg procedure (across all exposures and models). Shaded cells indicate *p* < 0.05. MileAge delta was standardised to a mean of zero and standard deviation (SD) of one; *β* are in SD units (1 SD = 3.8 years).

**Table 4.** Associations of loneliness and isolation with the Metabolomic Mortality Profile Score (MMPS)

|  | Model 1 (adj. age and sex) |  |  |  | Model 2 (full adjustment) |  |  |  | Model 3 (incl. body fat %) |  |  |  |
|  | *β* | 95% CI |  | *p* | *β* | 95% CI |  | *p* | *β* | 95% CI |  | *p* |
|---|---|---|---|---|---|---|---|---|---|---|---|---|
| Loneliness |  |  |  |  |  |  |  |  |  |  |  |  |
| No | Reference |  |  |  |  |  |  |  |  |  |  |  |
| Yes | 0.24 | 0.22 | 0.25 | <0.001 | 0.15 | 0.13 | 0.17 | <0.001 | 0.12 | 0.11 | 0.14 | <0.001 |
| 0 | Reference |  |  |  |  |  |  |  |  |  |  |  |
| 1 | 0.11 | 0.10 | 0.12 | <0.001 | 0.05 | 0.05 | 0.06 | <0.001 | 0.04 | 0.04 | 0.05 | <0.001 |
| 2 | 0.27 | 0.25 | 0.28 | <0.001 | 0.17 | 0.15 | 0.18 | <0.001 | 0.14 | 0.12 | 0.15 | <0.001 |
| Isolation |  |  |  |  |  |  |  |  |  |  |  |  |
| No | Reference |  |  |  |  |  |  |  |  |  |  |  |
| Yes | 0.24 | 0.23 | 0.26 | <0.001 | 0.15 | 0.13 | 0.16 | <0.001 | 0.14 | 0.13 | 0.15 | <0.001 |
| 0 | Reference |  |  |  |  |  |  |  |  |  |  |  |
| 1 | 0.13 | 0.12 | 0.14 | <0.001 | 0.08 | 0.07 | 0.08 | <0.001 | 0.06 | 0.06 | 0.07 | <0.001 |
| 2 | 0.28 | 0.27 | 0.30 | <0.001 | 0.17 | 0.16 | 0.19 | <0.001 | 0.16 | 0.15 | 0.17 | <0.001 |
| 3 | 0.47 | 0.42 | 0.52 | <0.001 | 0.30 | 0.25 | 0.35 | <0.001 | 0.29 | 0.25 | 0.33 | <0.001 |
| Loneliness and isolation |  |  |  |  |  |  |  |  |  |  |  |  |
| Neither | Reference |  |  |  |  |  |  |  |  |  |  |  |
| Lonely | 0.21 | 0.19 | 0.22 | <0.001 | 0.13 | 0.12 | 0.15 | <0.001 | 0.11 | 0.09 | 0.12 | <0.001 |
| Isolated | 0.22 | 0.21 | 0.24 | <0.001 | 0.14 | 0.12 | 0.15 | <0.001 | 0.13 | 0.12 | 0.14 | <0.001 |
| Both | 0.42 | 0.39 | 0.45 | <0.001 | 0.26 | 0.23 | 0.30 | <0.001 | 0.24 | 0.21 | 0.27 | <0.001 |

*Note:* CI = confidence interval. Model 1–adjusted for chronological age and sex; Model 2–adjusted for chronological age, sex, ethnicity, highest educational/professional qualification, annual gross household income and Townsend deprivation index; Model 3–adjusted for chronological age, sex, ethnicity, highest educational/professional qualification, annual gross household income, Townsend deprivation index and body fat percentage. *P*-values shown are corrected for multiple testing using the Benjamini-Hochberg procedure (across all exposures and models). Shaded cells indicate *p* < 0.05.

Being socially isolated was associated with a higher MileAge delta (β = 0.07, 95% CI 0.05-0.08, *p* < 0.001) and MMPS (β = 0.15, 95% CI 0.13-0.16, *p* < 0.001) (Figure 1). Both scores showed a clear dose-response pattern. Being somewhat isolated, isolated and very isolated were associated with β = 0.02, 0.08 and 0.11 for MileAge delta, and with β = 0.08, 0.17 and 0.30 for the MMPS (all *p* < 0.001) (Figures S3 and S4; Tables 3 and 4).

Compared with being neither lonely nor isolated, being lonely only was associated with a higher MileAge delta (β = 0.05, 95% CI 0.03-0.07, *p* < 0.001) and MMPS (β = 0.13, 95% CI 0.12-0.15, *p* < 0.001), as was being isolated only (β = 0.06, 95% CI 0.05-0.08, *p* < 0.001 and β = 0.14, 95% CI 0.12-0.15, *p* < 0.001) (Figure 1). The strongest associations were amongst those who were both lonely and isolated (β = 0.12, 95% CI 0.08-0.15, *p* < 0.001 and β = 0.26, 95% CI 0.23-0.30, *p* < 0.001) (Tables 3 and 4).

Across analyses, associations with the MMPS were at least twice as large as those with MileAge delta (both in standard deviation units).

### Associations with MileAge delta were similar by sex and weaker at older ages

Sex and age-stratified sample characteristics and models are presented in Tables S4-S13 and Figures S5-S8. Associations of loneliness and isolation with MileAge delta did not differ statistically by sex or age group (Table S10) and were generally consistent across subgroups, with three exceptions. Being somewhat lonely was associated with a higher MileAge delta in females (β = 0.02, 95% CI 0.01-0.03, *p* = 0.004) but not in males (Table S8). In those aged 65 and older, neither being lonely nor being somewhat or very isolated was statistically significantly associated with MileAge delta (Figure S6; Table S9). When age was treated as a continuous variable, all interactions were statistically significant, indicating that associations with MileAge delta weaken with age (Table S10). For example, the estimate for being both lonely and isolated decreased by 0.009 standard deviations per additional year of age (β = - 0.009, 95% CI -0.013 to -0.004, *p* < 0.001). For the MMPS, some interactions reached statistical significance, but none did so consistently across models (Table S13).

### Loneliness, isolation and metabolomic ageing predicted cardiometabolic outcomes

Sample sizes, follow-up times and incidence rates for cardiometabolic outcomes are presented in Table S14. A total of 92,688 individuals developed at least one cardiometabolic condition over a median follow-up of 13.70 years (IQR = 1.34). Numbers of incident cases ranged from 2,223 for liver cirrhosis to 64,987 for hypertension, and incidence rates from 0.35 to 14.99 per 1,000 person-years for the same outcomes (25.76 for any cardiometabolic outcome).

A higher MileAge delta was associated with increased hazards of all outcomes (Figure 2A), with attenuation mostly after adjustment for body fat percentage (Figure S9; Table S15).

**Figure 2.**
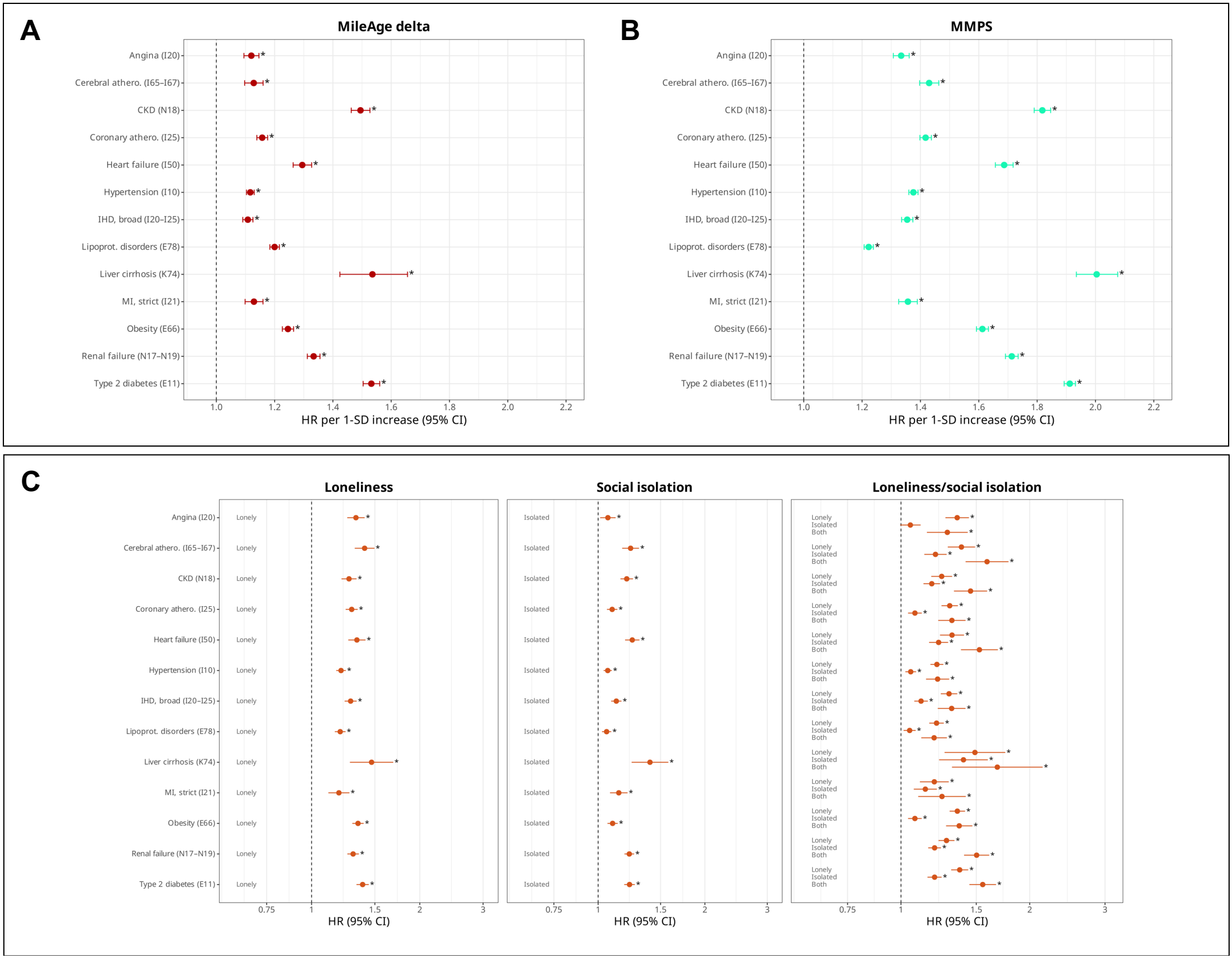
Loneliness, social isolation, metabolomic ageing and cardiometabolic outcomes. **(A)** Estimates shown are hazard ratios (HR) and 95% confidence intervals from Cox proportional hazards models for incident cardiometabolic outcomes associated with MileAge delta. Sample sizes are reported in Table S15. **(B)** Estimates shown are hazard ratios (HR) and 95% confidence intervals from Cox proportional hazards models for incident cardiometabolic outcomes associated with the MMPS. Sample sizes are reported in Table S16. **(C)** Estimates shown are hazard ratios (HR) and 95% confidence intervals from Cox proportional hazards models for incident cardiometabolic outcomes by loneliness (yes/no), social isolation (yes/no) and their cross-classification (neither, lonely, isolated, both). Sample sizes are reported in Tables S17, S19 and S21. **(A** to **C)** athero. = atherosclerosis; CI = confidence interval; CKD = chronic kidney disease; HR = hazard ratio; IHD = ischaemic heart disease; lipoprot. = lipoprotein; MI = myocardial infarction; MMPS = Metabolomic Mortality Profile Score; SD = standard deviation. Estimates shown are from Model 2, adjusted for chronological age, sex, ethnicity, highest educational/professional qualification, annual gross household income and Townsend deprivation index. For MileAge delta and the MMPS, hazard ratios are per 1-SD increase; for loneliness and isolation, hazard ratios are relative to the reference category (not lonely, not isolated, or neither). Estimates from the minimally adjusted model (Model 1) and the model additionally adjusted for body fat percentage (Model 3) are shown in Figures S9-S15. Hazard ratios are shown on a log scale. Time since the baseline assessment (in days) was used as the underlying time axis. Asterisks indicate statistically significant associations, after correcting *p*-values for multiple testing using the Benjamini-Hochberg procedure. Correction was applied across all outcomes and adjustment models, and, for loneliness and isolation, within each exposure.

Hazard ratios ranged from HR = 1.11 (95% CI 1.09-1.13, *p* < 0.001) for ischaemic heart disease to HR = 1.54 (95% CI 1.42-1.66, *p* < 0.001) for liver cirrhosis, with strong associations also observed for type 2 diabetes (HR = 1.53, 95% CI 1.50-1.56, *p* < 0.001) and chronic kidney disease (HR = 1.49, 95% CI 1.46-1.53, *p* < 0.001). The MMPS showed broadly similar but stronger associations (Figure 2B), with hazard ratios ranging from HR = 1.22 (95% CI 1.21-1.24, *p* < 0.001) for lipoprotein disorders to HR = 2.00 (95% CI 1.93-2.08, *p* < 0.001) for liver cirrhosis (Figure S10; Table S16).

Being lonely was associated with elevated hazards of all cardiometabolic outcomes (Figure 2C). Hazard ratios ranged from HR = 1.19 (95% CI 1.11-1.27) for myocardial infarction to HR = 1.47 (95% CI 1.28-1.69) for liver cirrhosis (all *p* < 0.001) (Figure S11; Table S17). A dose-response pattern was observed, with being somewhat lonely associated with consistently elevated but smaller hazards compared with being lonely (Figure S12; Table S18). For type 2 diabetes, for example, hazard ratios were HR = 1.18 (95% CI 1.15-1.21) and HR = 1.46 (95% CI 1.41-1.52), respectively (both *p* < 0.001).

Social isolation was associated with elevated hazards of all outcomes (*p* ≤ 0.014) (Figure 2C), except for obesity in the body fat-adjusted model (HR = 1.03, 95% CI 0.99-1.06, *p* = 0.113) (Figure S13; Table S19). Hazard ratios ranged from HR = 1.06 for hypertension (95% CI 1.04-1.09) and lipoprotein disorders (95% CI 1.03-1.09) to HR = 1.40 (95% CI 1.24-1.58) for liver cirrhosis. A dose-response pattern was observed for most outcomes (Figure S14), but being very isolated was not statistically significantly associated with angina, hypertension and lipoprotein disorders, nor was being somewhat isolated with angina (Table S20).

In the cross-classification analysis, being lonely only, isolated only or both was associated with elevated hazards of most outcomes (Figure 2C). Individuals who were both lonely and isolated generally had the highest hazards (range: HR = 1.20, 95% CI 1.12-1.28, *p* < 0.001 for lipoprotein disorders to HR = 1.68, 95% CI 1.32-2.14, *p* < 0.001 for liver cirrhosis) (Figure S15; Table S21). Associations for being isolated only were smaller than for being lonely only, and for angina did not reach statistical significance after full adjustment (HR = 1.05, 95% CI 1.00-1.11, *p* = 0.073).

Exposure-specific Schoenfeld tests indicated non-proportionality (*p* < 0.1) in 90 of 195 models for loneliness and isolation, 24 of 39 for MileAge delta and 37 of 39 for the MMPS (Table S22). In models allowing time-varying effects, hazard ratios were generally largest early in follow-up and attenuated over time (for example, HR = 1.85 at 2 years and HR = 1.64 at 10 years for the MMPS and heart failure, and HR = 1.52 and HR = 1.30 for loneliness and heart failure), but the direction of associations was unchanged (Figure S16; Table S23).

### Genome-wide association analyses

We performed GWAS of loneliness (*N* = 243,672), social isolation (*N* = 244,617), MileAge delta (*N* = 211,595) and the MMPS (*N* = 211,235) across 7.2 million quality-controlled imputed variants (Table S24). After linkage disequilibrium (LD) clumping (*r^2^* ≤ 0.1, 500 kb window, *p* < 5×10^-8^), we identified three independent genome-wide significant loci each for loneliness and isolation, consistent with their modest SNP heritability (h^2^_SNP_ = 0.042 [SE = 0.002] and 0.039 [0.003], respectively). MileAge delta and the MMPS were substantially more heritable (h^2^_SNP_ = 0.102 [0.006] and 0.121 [0.006]), yielding 351 and 277 loci, respectively. Genomic inflation factors (λ_GC_) ranged from 1.15 to 1.34 and λ_GC_ scaled to *N* = 1,000 were ≤ 1.002 for all traits, consistent with polygenic signal in large samples rather than systematic bias. This was supported by LD score regression (Bulik-Sullivan et al., 2015): intercepts were close to unity (range: 1.018-1.082), with attenuation ratios indicating that at most 14% of the observed inflation was attributable to confounding rather than polygenic signal (ratios: 0.087-0.140). Manhattan plots are shown in Figure 3. The nearest protein-coding genes to the lead variants were *GRIA1*, *PHF2* and *TCF4* for loneliness and *BARHL2*, *KLHL29* and *DCC* for social isolation (Supplementary Data 1).

**Figure 3.**
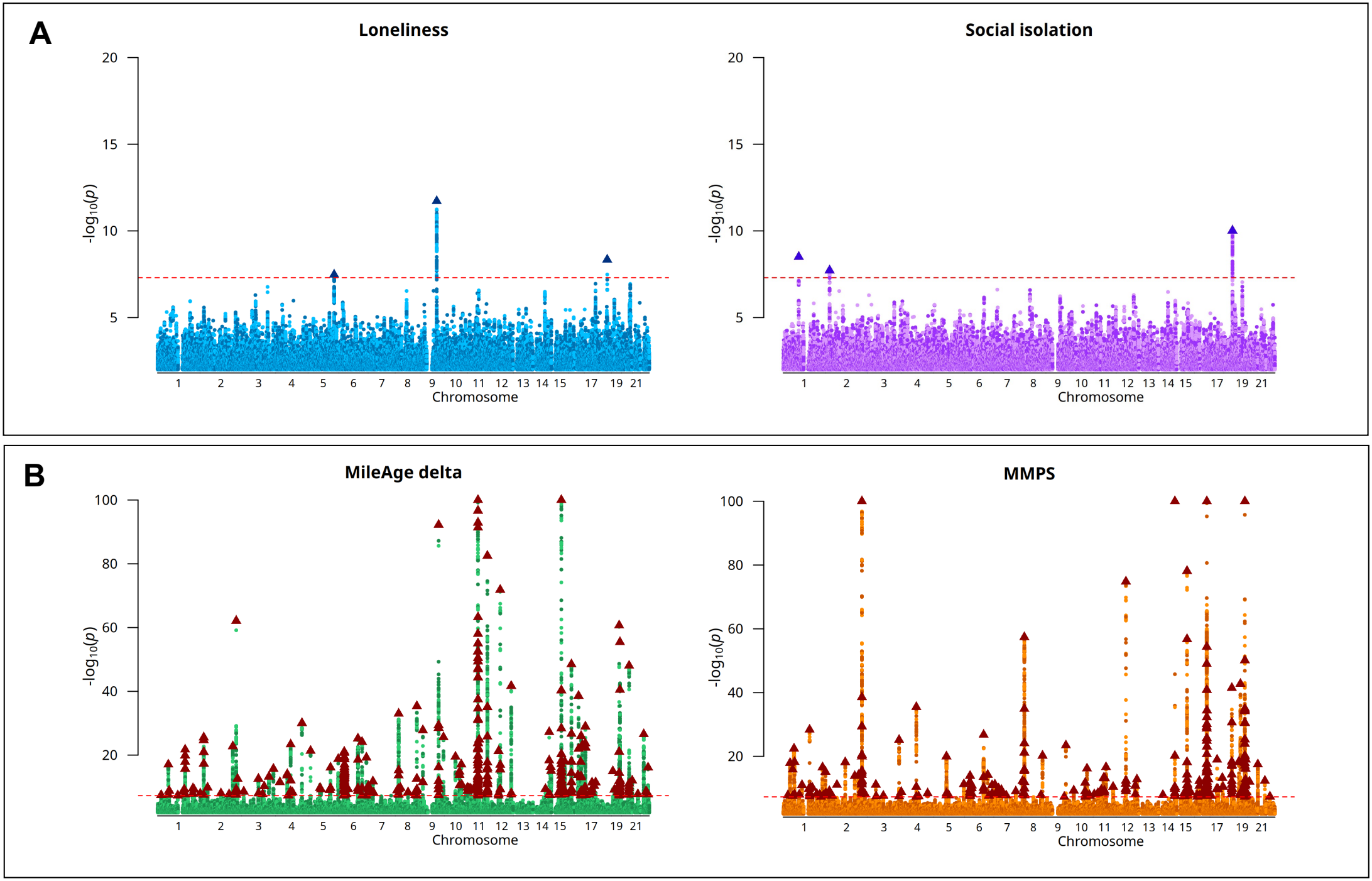
Genome-wide association studies of loneliness, social isolation and metabolomic ageing. **(A)** Manhattan plots for loneliness (*N* = 243,672; blue) and social isolation (*N* = 244,617; purple). Three independent loci were identified for each trait. **(B)** Manhattan plots for MileAge delta (*N* = 211,595; green) and the MMPS (*N* = 211,235; orange). 351 and 277 independent loci were identified for MileAge delta and the MMPS, respectively. **(A** and **B)** The x-axis shows chromosomal position, and the y-axis shows -log₁₀(p). The dashed red horizontal line indicates the genome-wide significance threshold (*p* < 5×10^-^⁸). Filled triangles indicate independent genome-wide significant loci after LD clumping (*r*² ≤ 0.1, 500 kb window) using the 1000 Genomes Project Phase 3 European reference panel. Filled triangles at the y-axis ceiling indicate variants whose -log₁₀(p) exceeded the upper axis limit. Chromosomes 16, 18, 20 and 22 are unlabelled to avoid overlap. MMPS = Metabolomic Mortality Profile Score.

### Mendelian randomisation and mediation analyses

MR estimates of the effects of loneliness and social isolation on MileAge delta (β = -0.11, 95% CI -0.75 to 0.54, *p* = 0.740 and β = -0.38, 95% CI -1.63 to 0.87, *p* = 0.740, respectively) (Figure 4A) and the MMPS (β = 0.18, 95% CI -0.00 to 0.36, *p* = 0.113 and β = 0.11, 95% CI -0.08 to 0.31, *p* = 0.264, respectively) were not statistically significant (Table S25). For both scores, the MR confidence intervals were wide and included effects as large as the cross-sectional associations (approximately 0.1 years of MileAge delta and 0.1 SD of the MMPS per score unit).

**Figure 4.**
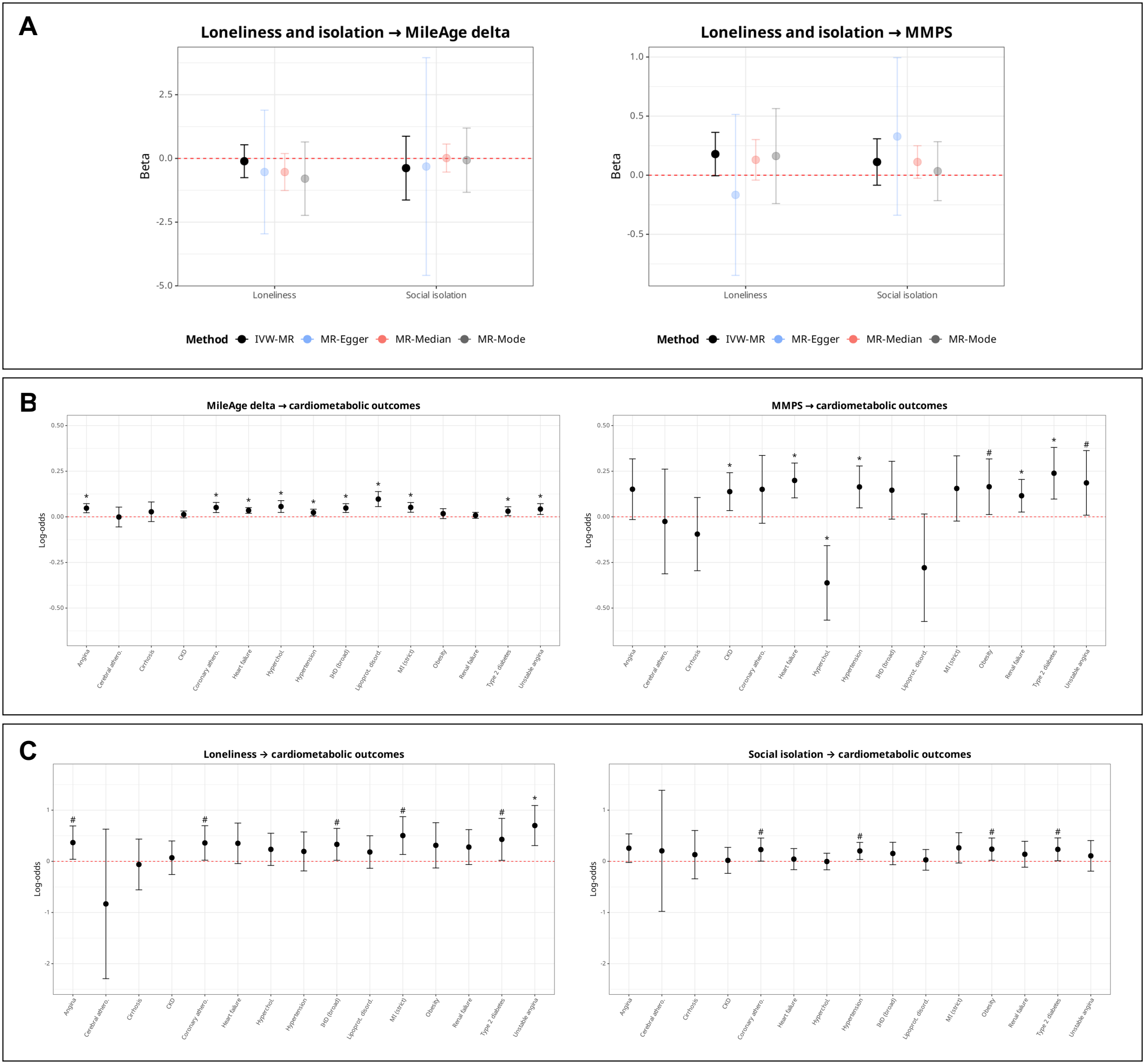
Two-step Mendelian randomisation (MR) analyses of loneliness, social isolation, metabolomic ageing and cardiometabolic outcomes. (A) Estimates shown are betas and 95% confidence intervals from Mendelian randomisation analyses of the effect of loneliness and social isolation on MileAge delta (left) and the MMPS (right); four MR methods are shown: inverse variance weighted (IVW-MR), MR-Egger, weighted median (MR-Median) and weighted mode (MR-Mode). The left and right sub-panels are shown on independent y-axes, as the two metabolomic scores are on different scales. (B) Estimates shown are IVW-MR log-odds and 95% confidence intervals from Mendelian randomisation analyses of the effect of MileAge delta (left) and the MMPS (right) on cardiometabolic outcomes. (C) Estimates shown are IVW-MR log-odds and 95% confidence intervals from Mendelian randomisation analyses of the total effect of loneliness (left) and social isolation (right) on cardiometabolic outcomes. (B and C) The primary IVW-MR estimates are shown; estimates from the sensitivity analyses (MR-Egger, weighted median and weighted mode) are shown in Figures S18-S21. (A to C) athero. = atherosclerosis; CKD = chronic kidney disease; IHD = ischaemic heart disease; lipoprot. = lipoprotein; MI = myocardial infarction; MMPS = Metabolomic Mortality Profile Score. Asterisks indicate statistically significant associations, after correcting *p*-values for multiple testing using the Benjamini-Hochberg procedure. Hash symbols indicate nominally significant associations (unadjusted *p* < 0.05).

MileAge delta had statistically significant positive effects on 10 of the 15 cardiometabolic outcomes (Figure 4B; Table S26). The MMPS had statistically significant effects on chronic kidney disease, heart failure, hypertension, renal failure and type 2 diabetes, nominally significant effects on obesity and unstable angina, alongside a statistically significant inverse effect on hypercholesterolaemia (Table S26).

Loneliness had a statistically significant effect on unstable angina, and nominally significant effects on angina, coronary atherosclerosis, ischaemic heart disease, myocardial infarction and type 2 diabetes. Social isolation had nominally significant effects on coronary atherosclerosis, hypertension, obesity and type 2 diabetes (Figure 4C; Table S27). For these outcomes, we estimated the proportions of the effects of loneliness and isolation mediated through MileAge delta and the MMPS (Figure S17). The estimated proportions mediated through the MMPS ranged from 5% (unstable angina) to 10% (type 2 diabetes) for loneliness and from 7% (coronary atherosclerosis) to 11% (type 2 diabetes) for isolation, whereas those through MileAge delta were close to zero; all confidence intervals included zero (Table S28).

Genetic instrument quality control statistics are reported in Table S29 and results for all MR methods in Figures S18-S21 and Tables S30-S34. Variant-level associations with exposures and outcomes are provided in Supplementary Data 2. Instruments for loneliness (33 SNPs) and social isolation (38-39 SNPs) had mean *F*-statistics of 24.8 and 24.1 (ranges 20.9-49.6 and 20.9-41.9, respectively). Instruments for MileAge delta (117-119 SNPs) and the MMPS (106 SNPs) were considerably stronger, with mean *F*-statistics of 116.0-117.5 and 94.1-94.2 (ranges 29.8-3533.3 and 29.7-1273.0, respectively). Weighted median estimates were directionally consistent with 27 of the 28 at least nominally significant IVW-MR estimates, although typically attenuated, whereas the less precise weighted mode and MR-Egger estimates were directionally consistent for 23 and 17 of these, respectively.

Heterogeneity across instruments was substantial in most analyses, including 28 of 30 analyses of metabolomic ageing on cardiometabolic outcomes (Table S35). MR-Egger intercepts were statistically significant in 16 of 64 analyses, 13 of which had at least nominally significant IVW-MR estimates (Table S36). For MileAge delta, these included angina, coronary atherosclerosis, hypertension, myocardial infarction and type 2 diabetes (all intercept = 0.01, SE < 0.01, *p* ≤ 0.042). For the MMPS, they included chronic kidney disease, heart failure, hypercholesterolaemia, hypertension, obesity, renal failure and type 2 diabetes (all intercept = 0.01, SE ≤ 0.01, *p* ≤ 0.048), as well as the effect of social isolation on hypertension (intercept = 0.01, SE < 0.01, *p* = 0.038).

Leave-one-out estimates for the effects of loneliness and isolation on MileAge delta and the MMPS remained within the 95% confidence intervals of the overall estimates (Figures S22 and S23). For the effects of metabolomic ageing, rs174528 (*FADS1/FADS2* locus) was the most influential instrument for MileAge delta across cardiometabolic outcomes, with maximum absolute deviations of up to 50% of the overall IVW-MR estimate (unstable angina and hypertension), and rs7412 (*APOE*) was most influential for hypercholesterolaemia (33%) (Figure S24). For the MMPS, rs7412 was more influential, with maximum absolute deviations of 68%, 58% and 50% of the overall IVW-MR estimates for unstable angina, hypercholesterolaemia and hypertension, respectively; rs1047891 was similarly influential for chronic kidney disease and renal failure (both 50%) (Figure S25). Removing these variants changed the magnitude but did not reverse the direction of these estimates. Leave-one-out analyses for the effects of loneliness and isolation on cardiometabolic outcomes were robust, with maximum absolute deviations of 11-26% of the overall estimate and no recurrent influential instrument across outcomes, other than rs1959759 for the closely related coronary outcomes of loneliness (Figure S26).

Given the known pleiotropic effects of *APOE* and *FADS1/FADS2* on lipid metabolism and cardiovascular risk, we repeated the analyses of metabolomic ageing excluding instruments within these regions (Table S37). For MileAge delta, all ten statistically significant estimates remained at least nominally significant, and most became larger (by 22-68%), although the estimate for type 2 diabetes no longer survived correction for multiple testing. For the MMPS, excluding the *APOE* region strengthened the estimates for coronary outcomes, which became statistically significant. It also attenuated the inverse estimates for hypercholesterolaemia and lipoprotein disorders towards the null and left those for chronic kidney disease and renal failure only nominally significant. Excluding the *FADS1/FADS2* region had little effect.

## Discussion

In this large-scale prospective study of over 200,000 UK Biobank participants, we found that both loneliness and social isolation were associated with advanced metabolomic ageing across two complementary indices – MileAge delta and the MMPS – as well as elevated risk across a broad spectrum of incident cardiometabolic outcomes. MR analyses were consistent with causal effects of loneliness and isolation on several cardiometabolic outcomes but could not establish whether metabolomic ageing lies on this pathway. The observational associations demonstrated dose-response relationships, remained robust following adjustment for socioeconomic confounders and were strongest amongst individuals who were both lonely and isolated, consistent with cumulative effects.

To put these effect sizes into context, after covariate adjustment, being lonely or being isolated was associated with a MileAge delta approximately 3 months higher than not being so (0.22 and 0.26 years, respectively; 0.06 and 0.07 SD) and being both lonely and isolated with a MileAge delta approximately 5 months higher than being neither (0.44 years; 0.12 SD). These magnitudes are similar to those reported for PhenoAge acceleration in UK Biobank (approximately 3 months for loneliness and 4 months for isolation) (Mao et al., 2026), suggesting convergence across biological ageing measures derived from clinical biomarkers and from the metabolome. Associations with MileAge delta were similar in males and females and weakened with age, perhaps because loneliness and isolation are more normative, and thus potentially less physiologically disruptive, in later life. Together, these findings provide evidence that loneliness and isolation are associated with systemic metabolic dysregulation relevant to cardiometabolic disease processes, extending previous mechanistic research, which has rarely examined metabolic pathways.

Additionally, MR analyses suggested causal effects of both loneliness and isolation on coronary atherosclerosis and type 2 diabetes, with loneliness additionally linked to angina, ischaemic heart disease, myocardial infarction and unstable angina, and isolation linked to hypertension and obesity. These estimates were directionally consistent with the prospective observational associations, although most reached only nominal statistical significance.

Differences between loneliness and isolation in which outcomes reached nominal significance should be interpreted cautiously, as the two were not compared formally. They are, however, in line with previous findings suggesting that loneliness more strongly predicts psychologically mediated outcomes (including those commonly comorbid with depression) and that isolation is more tightly linked to outcomes involving HPA axis and sympathetic nervous system dysregulation (Paul, Bu, & Fancourt, 2021; Xiao et al., 2024). We also found MR evidence of effects of MileAge delta on most cardiometabolic outcomes and of the MMPS on several, extending previous observational associations with age-related morbidity and mortality (Mutz et al., 2026; Mutz et al., 2024; Zhang et al., 2024). Associations with the MMPS were stronger than those with MileAge delta, both cross-sectionally and prospectively, which may indicate that mortality-linked metabolic dysregulation is more proximally related to cardiometabolic pathology than deviation from normative ageing. In MR analyses, however, MileAge delta had statistically significant effects on more outcomes than the MMPS. These results support the broader validity of metabolomic ageing measures as biomarkers of cardiometabolic risk rather than merely correlates of existing disease.

Horizontal pleiotropy may have influenced the MR estimates for metabolomic ageing. Metabolomic ageing measures are highly polygenic and biologically heterogeneous, and the substantial heterogeneity across instruments may indicate that distinct sets of variants influence cardiometabolic outcomes through different biological pathways (Foley, Mason, Kirk, & Burgess, 2021). MR-Egger intercepts suggested directional pleiotropy for several effects of metabolomic ageing, although weighted median estimates were directionally consistent with nearly all IVW-MR estimates. Sensitivity analyses also highlighted influential variants within the *APOE* and *FADS1/FADS2* loci, both of which have extensive pleiotropic effects on lipid metabolism and cardiovascular risk; *FADS1/FADS2* variants have also been implicated in psychiatric disorders (Gilchrist et al., 2025), which are closely linked to loneliness. Excluding these regions did not weaken the MileAge delta estimates, most of which became larger. One of the *APOE* variants (rs7412) was associated with a higher MMPS but with lower risks of hypercholesterolaemia and coronary outcomes. Excluding the *APOE* region attenuated the inverse MMPS estimates for hypercholesterolaemia and lipoprotein disorders and strengthened those for coronary outcomes, which became statistically significant, suggesting that *APOE* variants had masked these effects.

Whether metabolomic ageing lies on the pathway from loneliness and isolation to cardiometabolic outcomes remains unresolved. MR estimates for MileAge delta were negative but imprecise, with confidence intervals that included effects as large as the cross-sectional associations. There was weak evidence of an effect of loneliness on the MMPS, consistent in direction with a recent MR study that reported an imprecisely estimated effect of genetic liability to loneliness on PhenoAge acceleration (Mao et al., 2026). Formal mediation analyses found non-significant mediation for all outcomes examined; the estimated proportions mediated through the MMPS were small (5-11%), but their confidence intervals did not exclude mediation of up to about a quarter (loneliness) to a third (isolation) of the total effect. Beyond limited precision, several factors may explain the weaker MR evidence for effects of loneliness and isolation on metabolomic ageing. First, the composite metabolomic signatures capture perturbations across multiple physiological systems rather than single-pathway abnormalities (Huang et al., 2025). It is therefore possible that loneliness and isolation are causally linked to alterations in metabolic homeostasis detectable at the plasma metabolome level, but not to the metabolic profiles captured in the two indices we explored. Second, the relatively low SNP heritability and limited number of genome-wide significant loci for loneliness and social isolation reduced statistical power for MR analyses (which also necessitated a relaxed instrument selection threshold), although all instruments had *F*-statistics above 20, making weak instrument bias less likely. Psychosocial exposures are also largely environmentally determined and context-dependent, limiting the proportion of variance that can be explained genetically. Resolving this question will require larger GWAS of loneliness and isolation to provide stronger instruments and repeated metabolomic measurements within individuals. If the small proportions mediated through the MMPS are confirmed with stronger genetic instruments, most of the cardiometabolic risk associated with loneliness and isolation would operate through pathways other than metabolomic ageing, such as neuroendocrine, inflammatory and behavioural mechanisms. Interventions that address metabolic risk factors alone would then be unlikely to offset the excess cardiometabolic risk of lonely and isolated adults.

This study has several strengths, including the large sample size, extensive metabolomic profiling, use of two complementary metabolomic ageing algorithms, prospective ascertainment of clinically relevant outcomes via linked health records, long follow-up period, GWAS in non-overlapping samples for each step of the MR analyses and triangulation of evidence through observational and MR approaches. The MR analyses also drew on large outcome GWAS from a meta-analysis of the FinnGen study, which comprises over 500,000 Finnish participants (Kurki et al., 2023), and the Million Veteran Program, a US Department of Veterans Affairs biobank with over 635,000 participants from diverse ancestries (Verma et al., 2024). However, several limitations should be considered. First, loneliness and social isolation were assessed using brief measures and do not fully capture the multidimensional nature of social disconnection. Second, associations with metabolomic ageing were cross-sectional, so their direction cannot be established, and residual confounding remains possible despite extensive adjustment, particularly for unmeasured behavioural or psychological factors. Exposures were also measured only once at baseline, and prospective associations were generally strongest in the first years of follow-up and attenuated thereafter, which may reflect changes in loneliness, isolation and metabolic profiles over time or partly reverse causation from undiagnosed disease. Third, UK Biobank participants are healthier and socioeconomically advantaged relative to the general UK population, potentially limiting generalisability and attenuating effect estimates due to healthy volunteer bias (Fry et al., 2017). Fourth, the metabolomic data were derived from non-fasting plasma samples, although prior work suggests that many Nightingale biomarkers remain highly informative under non-fasting conditions (Würtz et al., 2017). Moreover, the coverage of the Nightingale Health platform used to develop both metabolomic scores is lipid and lipoprotein focussed, potentially omitting certain metabolites linked to ageing (e.g., cortisol and other steroid hormones, and bile acids). Fifth, ascertainment of cardiometabolic diagnoses relied on multiple data sources (including primary care data, hospital inpatient records, death registry data and self-reported physician diagnosis), which may have included misclassifications or misdiagnoses, or varied depending on individuals’ age at diagnosis and disease severity. Outcomes were also not mutually exclusive and are clinically interrelated, so associations across outcomes are not independent. Finally, although MR strengthens causal inference, horizontal pleiotropy cannot be fully excluded, particularly for phenotypes with modest heritability. MR further relies on gene-environment equivalence, that is, that genetically and environmentally induced variation in an exposure have equivalent effects on the outcome (Davey Smith, Hemani, & Ebrahim, 2026). This may not hold for loneliness and social isolation, for which genetic liability may partly capture related traits (e.g., personality or mental health) rather than the situational circumstances that commonly give rise to them.

In conclusion, we found that loneliness and social isolation were associated with advanced metabolomic ageing and elevated risk across multiple cardiometabolic outcomes in a large prospective cohort. These findings extend previous mechanistic research on loneliness and isolation that has focused on neuroendocrine, inflammatory and behavioural pathways to disease. MR analyses were consistent with causal effects of loneliness and isolation on several cardiometabolic outcomes, whereas whether metabolomic ageing mediates these effects could not be established with current genetic instruments. Collectively, these results underscore the importance of social relationships as determinants of cardiovascular and metabolic health and support future metabolomics research on loneliness and isolation. Given that the pathophysiology of most age-related diseases involves changes in the metabolome, such research has important implications beyond cardiometabolic health to public health more generally.

## Acknowledgments

JM is funded by the King’s Prize Fellowship, a 2024 NARSAD Young Investigator Grant from the Brain & Behavior Research Foundation (ID 32776) and the UK Medical Research Council (MR/X021149/1). Computational analyses were supported by King’s Computational Research, Engineering and Technology Environment (CREATE). This research has been conducted using the UK Biobank Resource under Application Number 45514. We want to acknowledge the participants and investigators of the FinnGen study and the Million Veteran Program.

## Financial disclosures

The authors declare no conflict of interest.

## Authorship contributions

JM and DF conceived the idea of the study, interpreted the findings and wrote the manuscript. JM acquired the data, performed the statistical analysis and data visualisation. LG provided methodological support. All authors read, revised and approved the final manuscript.

## Ethics

Ethical approval for the UK Biobank study has been granted by the National Information Governance Board for Health and Social Care and the NHS North West Multicentre Research Ethics Committee (11/NW/0382). No project-specific ethical approval is needed.

## Data availability

The data used are available to all *bona fide* researchers for health-related research that is in the public interest, subject to an application process and approval criteria. Study materials are publicly available online at http://www.ukbiobank.ac.uk. GWAS summary statistics generated in this study will be shared upon publication.

## Supplementary material

Supplementary information is available online.

## Notes

### Competing Interest Statement

The authors have declared no competing interest.

