## Supplementary information for "Social isolation and loneliness are linked to metabolomic ageing and cardiometabolic risk"

This material accompanies the article


**Table of contents:**



- Supplementary methods ... 2
- Sample flowchart MileAge delta ... 9
- Sample flowchart MMPS ... 10
- Associations MileAge delta ... 11
- Associations MMPS ... 12
- Sample characteristics MileAge delta by sex ... 13
- Sample characteristics MMPS by sex ... 14
- Sample characteristics MileAge delta by age group ... 15
- Sample characteristics MMPS by age group ... 16
- Sex-stratified associations MileAge delta ... 17
- Age-stratified associations MileAge delta ... 19
- Cross-product interactions MileAge delta ... 21
- Sex-stratified associations MMPS ... 22
- Age-stratified associations MMPS ... 24
- Cross-product interactions MMPS ... 26
- Sample sizes incident cardiometabolic outcomes ... 27
- MileAge delta and cardiometabolic outcomes ... 28
- MMPS and cardiometabolic outcomes ... 30
- Loneliness and cardiometabolic outcomes ... 32
- Social isolation and cardiometabolic outcomes ... **Error! Bookmark not defined.**
- Loneliness/social isolation and cardiometabolic outcomes ... **Error! Bookmark not defined.**
- Proportional hazards assumption tests ... **Error! Bookmark not defined.**
- Time-varying hazard ratios ... 47
- GWAS quality control and SNP heritability ... 55
- MR effects of loneliness and isolation on metabolomic ageing ... 56
- MR effects of metabolomic ageing on cardiometabolic outcomes ... 57
- MR effects of loneliness and isolation on cardiometabolic outcomes ... 58
- Two-step MR for mediation ... 59
- Genetic instrument QC ... 61
- MR sensitivity loneliness and isolation metabolomic ageing ... 62
- MR sensitivity MileAge delta cardiometabolic outcomes ... 63
- MR sensitivity MMPS cardiometabolic outcomes ... 66
- MR sensitivity loneliness cardiometabolic outcomes ... 69
- MR sensitivity social isolation cardiometabolic outcomes ... 72
- MR heterogeneity tests ... 75
- MR-Egger intercept test ... 77
- MR leave-one-out analysis ... 79
- MR excluding APOE and FADS1/FADS2 regions ... 84

### Supplementary methods

#### Questionnaire items on loneliness and social isolation

**Table S1.** Response options for items on loneliness and social isolation

| |
| --- |
| Loneliness |
| “Do you often feel lonely?” (Field 2020) |
| Yes |
| No |
| Do not know |
| Prefer not to answer |
| “How often are you able to confide in someone close to you?” (Field 2110) |
| Almost daily |
| 2-4 times a week |
| About once a week |
| About once a month |
| Once every few months |
| Never or almost never |
| Do not know |
| Prefer not to answer |
| Social isolation |
| “Including yourself, how many people are living together in your household?” (Field 709) |
| Number of people in household (numeric) |
| Do not know |
| Prefer not to answer |
| “How often do you visit friends or family or have them visit you?” (Field 1031) |
| Almost daily |
| 2-4 times a week |
| About once a week |
| About once a month |
| Once every few months |
| Never or almost never |
| No friends/family outside household |
| Do not know |
| Prefer not to answer |
| “Which of the following leisure/social activities do you attend once a week or more often?” (Field 6160) |
| Sports club or gym |
| Pub or social club |
| Religious group |
| Adult education class |
| Other group activity |
| None of the above |
| Prefer not to answer |

*Note:* UK Biobank data field IDs are given in parentheses after each item.

#### Missing data handling rules applied to binary loneliness and social isolation variables

##### Loneliness

1. If the response to one question was missing, “don’t know” or “prefer not to answer” and the response to the second question was scored 0, individuals were classified as not lonely.
2. If the response to one question was missing, “don’t know” or “prefer not to answer” and the response to the second question was scored 1, individuals were classified as missing data on loneliness.

3. If responses to both questions were missing, “don’t know” or “prefer not to answer”, individuals were classified as missing data on loneliness.

Social isolation

1. If the responses to two questions were scored 1 and the response to the third question was missing, “don’t know” or “prefer not to answer”, individuals were classified as socially isolated.
2. If two or more responses to questions were missing, “don’t know” or “prefer not to answer”, individuals were classified as missing data on social isolation.
3. If the responses to two questions were scored 0 and the response to the third question was missing, “don’t know” or “prefer not to answer”, individuals were classified as not socially isolated.
4. If the response to one question was scored 0, the response to one question was scored 1 and the response to the third question was missing, “don’t know” or “prefer not to answer”, individuals were classified as missing data on social isolation.

For the ordinal variables, participants classified under these rules were assigned the sum of their answered items.

#### Phenotypes

We performed genome-wide association studies (GWAS) of loneliness (ordinal score 0-2, $N = 243,672$), social isolation (ordinal score 0-3, $N = 244,617$), MileAge delta ($N = 211,595$) and the metabolomic mortality profile score (MMPS; $N = 211,235$). Participants with missing phenotype data were excluded. Participants contributing to the metabolomics GWAS were excluded from the loneliness and isolation GWAS, ensuring no sample overlap. All phenotypes were analysed as quantitative traits.

#### Genotyping and quality control

Details on genotype calling, quality control and imputation performed centrally by the UK Biobank (UKB) have been reported elsewhere (Bycroft et al., 2018). Individuals were genotyped using the UK BiLEVE Axiom ($N = 49,950$) or UK Biobank Axiom ($N = 438,427$) arrays. These data were imputed using the Haplotype Reference Consortium (HRC) and the combined UK10K and 1000 Genomes Project phase 3 reference panels, with imputed data available for 93,095,623 autosomal SNPs. We performed quality control of the directly genotyped data at both the individual and variant level following a previously described pipeline (Coleman et al., 2020). Individuals were excluded if they showed discordance between self-reported and genetic sex (phenotypic males with X-chromosome homozygosity FX < 0.9; phenotypic females with FX > 0.6), had unusual heterozygosity or missingness (> 5%), had a genotyping call rate < 98% or were related at third degree or closer (KING kinship coefficient $r > 0.044$). Related individuals were removed using a minimal-loss algorithm (e.g., excluding the child in a mother-father-child trio). Analyses were restricted to participants of European ancestry, defined using $k$-means clustering ($k = 4$) of the first two genetic principal components. Variants were excluded if they had minor allele frequency (MAF) < 0.01, call rate < 98% or Hardy-Weinberg equilibrium $p < 1 \times 10^{-8}$.

#### Genome-wide association analyses

GWAS analyses were performed using REGENIE (v.3.4.1) (Mbatchou et al., 2021), a C++ programme developed for whole-genome regression modelling of biobank-scale data. In step 1, a whole-genome regression model was fitted using stacked block ridge regression on the subset of quality-controlled directly genotyped SNPs (PLINK BED files), using a leave-one-chromosome-out (LOCO) approach to generate per-individual phenotype predictions. This approach captures genome-wide polygenic signal, relatedness and population structure while avoiding proximal contamination. SNPs were processed in blocks of 1,000. In step 2, imputed variants (UKB v3 imputed BGEN files) were tested for association with each phenotype, excluding poorly imputed (INFO $< 0.7$) and very rare (minor allele count $< 5$) variants. LOCO predictions from step 1 were used as an offset, ensuring well-calibrated SNP-level association tests. SNPs were processed in blocks of 400. Per-chromosome output files were merged and $p$-values back-transformed from the $\log_{10}$ scale. Chronological age, sex, assessment centre, genotyping batch number and the first six genetic PCs were included as covariates in both steps. Chronological age was included to ensure that genetic associations capture age-independent variation in each phenotype. Sex was included to account for mean-level sex differences in loneliness, isolation and metabolomic ageing. Assessment centre was included to control for systematic variation across recruitment sites. Genotyping batch was included to account for potential technical artefacts arising from differences in genotyping across batches. The first six genetic principal components were included to control for residual population stratification not captured by REGENIE’s whole-genome regression model. Genomic inflation was assessed using the genomic inflation factor ($\lambda_{GC}$), computed from the median chi-squared statistic, and $\lambda_{1000}$, the genomic inflation factor rescaled to an equivalent sample size of $N = 1{,}000$. SNP heritability and confounding due to population stratification were estimated using LD score regression (LDSC) (Bulik-Sullivan et al., 2015), with pre-computed European LD scores from the 1000 Genomes Project, excluding variants with $\chi^2 > 80$. The LDSC intercept and attenuation ratio were used to distinguish inflation attributable to polygenic signal from that due to confounding. Independent genome-wide significant loci were identified by LD clumping of variants with $p < 5 \times 10^{-8}$ using PLINK (v1.9) (Chang et al., 2015) and the 1000 Genomes Project phase 3 European reference panel, with a window of 500 kb and an $r^2$ threshold of 0.1.

#### Cardiometabolic outcome GWAS summary statistics

For cardiometabolic outcomes, existing GWAS summary statistics were obtained from FinnGen (release 12) and the Million Veteran Program (MVP) (https://mvp-ukbb.finngen.fi) to avoid sample overlap with the UK Biobank discovery sample used for our exposure and mediator GWAS. Inverse-variance weighted fixed-effects meta-analysis was performed by the consortium, including all ancestry groups with available data in MVP: admixed American (AMR/HIS), African (AFR) and European (EUR). Phenotypes spanned 15 cardiometabolic outcomes: metabolic drivers (obesity; type 2 diabetes; disorders of lipoprotein metabolism and other lipidaemias; hypercholesterolaemia), hepatic disease (cirrhosis of liver, NAS), vascular risk factors (hypertension), coronary diseases (coronary atherosclerosis; ischaemic heart disease, wide definition; angina pectoris; heart failure, strict; myocardial infarction, strict; unstable angina pectoris), cerebrovascular disease (cerebral atherosclerosis) and end-organ complications (chronic kidney disease; renal failure). Phenotype matching was performed by the consortium (https://storage.googleapis.com/finngen-public-data-12/meta_analysis/mvp_ukbb/README). Variants with imputation quality $r^2 < 0.6$ were excluded; in MVP, additional filters were applied for allele frequency differences $> 0.2$ compared to gnomAD. Heterogeneity was assessed with Cochran’s Q test. We derived cohort-specific sample sizes (FinnGen, MVP EUR, MVP AFR and MVP HIS) from case/control counts (https://mvp-ukbb.finngen.fi). Weighted allele counts were summed to derive a combined allele frequency and only variants with an allele frequency $\in [0.01, 0.99]$ and standard alleles (A/C/G/T) were retained.

**Table S2.** Cardiometabolic outcome GWAS sample sizes

| Outcome | FinnGen | | MVP EUR | | MVP AFR | | MVP HIS | | Total | | $N_{\text{effective}}$ |
|---|---|---|---|---|---|---|---|---|---|---|---|
| | $N_{\text{cases}}$ | $N_{\text{controls}}$ | $N_{\text{cases}}$ | $N_{\text{controls}}$ | $N_{\text{cases}}$ | $N_{\text{controls}}$ | $N_{\text{cases}}$ | $N_{\text{controls}}$ | $N_{\text{cases}}$ | $N_{\text{controls}}$ | |
| Angina | 44588 | 416171 | 37853 | 392239 | 7516 | 106211 | 3211 | 45239 | 93168 | 959860 | 339249 |
| Cerebral athero. | 440 | 499908 | 1244 | 454459 | | | | | 1684 | 954367 | 6721 |
| Cirrhosis | 1703 | 494803 | 13575 | 440700 | 5068 | 114971 | 2381 | 48183 | 22727 | 1098657 | 87958 |
| CKD | 12787 | 480448 | 64595 | 374886 | 21828 | 94266 | 5516 | 44129 | 104726 | 993729 | 360733 |
| Coronary athero. | 63307 | 416171 | 72689 | 363934 | 11332 | 105087 | 5189 | 43845 | 152517 | 929037 | 521620 |
| Heart failure | 37653 | 462695 | 59453 | 377030 | 15411 | 100787 | 3946 | 45502 | 116463 | 986014 | 412690 |
| Hyperchol. | 42985 | 420066 | 66705 | 357202 | 17709 | 94972 | 6233 | 41648 | 133632 | 913888 | 462202 |
| Hypertension | 154630 | 345634 | 326765 | 108097 | 94186 | 22542 | 30750 | 17669 | 606331 | 493942 | 869884 |
| IHD (broad) | 84088 | 416260 | 143232 | 280720 | 26866 | 83390 | 10191 | 37078 | 264377 | 817448 | 772443 |
| Lipoprot. disord. | 5471 | 420066 | 2308 | 448791 | 532 | 119428 | | | 8311 | 988285 | 32906 |
| MI (strict) | 31666 | 416171 | 39613 | 399292 | 7836 | 109218 | 2989 | 46689 | 82104 | 971370 | 302341 |
| Obesity | 31499 | 468693 | 172191 | 248150 | 52255 | 58643 | 21939 | 24377 | 277884 | 799863 | 681394 |
| Renal failure | 19900 | 480448 | 90023 | 339190 | 31004 | 81827 | 7970 | 40594 | 148897 | 942059 | 477587 |
| Type 2 diabetes | 82878 | 403489 | 156343 | 283166 | 51469 | 64357 | 19574 | 29653 | 310264 | 780665 | 839490 |
| Unstable angina | 17428 | 443161 | 16694 | 425037 | 3327 | 114055 | 1389 | 48326 | 38838 | 1030579 | 149658 |

*Note:* MVP = Million Veteran Program; EUR = European; AFR = African; HIS = admixed American. Blank cells indicate an ancestry group with no available summary statistics for that outcome. $N_{\text{effective}} = \Sigma\, 4 \times N_{\text{cases}} \times N_{\text{controls}} / (N_{\text{cases}} + N_{\text{controls}})$.

**Table S3.** Correspondence between incident cardiometabolic outcomes and GWAS endpoints

| Incident cardiometabolic outcomes | Cardiometabolic GWAS | Concordance |
|---|---|---|
| Metabolic drivers | | |
| Type 2 diabetes (E11) | Type 2 diabetes (T2D) | Concordant |
| Obesity (E66) | Obesity (E4_OBESITY) | Concordant |
| Disorders of lipoprotein metabolism and other lipidaemias (E78) | Disorders of lipoprotein metabolism and other lipidaemias (E4_LIPOPROT) | Concordant |
| | Hypercholesterolaemia (E4_HYPERCHOL) | No corresponding incident endpoint; tested only broader E78 category |
| Hepatic disease | | |
| Fibrosis and cirrhosis of the liver (K74) | Cirrhosis of liver, other/unspecified (CHIRHEP_NAS) | GWAS captures other/unspecified cirrhosis only; broader incident endpoint |
| Vascular risk factors | | |
| Hypertension (I10) | Hypertension (I9_HYPTENS) | Concordant |
| Coronary & myocardial outcomes | | |
| Coronary atherosclerosis (I25) | Coronary atherosclerosis (I9_CORATHER) | Concordant |
| Ischaemic heart disease (I20-I25) | Ischaemic heart disease, wide (I9_IHD) | Concordant; GWAS uses broader case definition |
| Angina pectoris (I20) | Angina pectoris (I9_ANGINA) | Incident endpoint includes unstable angina (below) |
| | Unstable angina pectoris (I9_UAP) | No separate incident endpoint; included within I20 |
| Myocardial infarction (I21) | Myocardial infarction, strict (I9_MI_STRICT) | Concordant; GWAS uses strict case definition |
| Heart failure (I50) | Heart failure, strict (I9_HEARTFAIL) | Concordant; GWAS uses strict case definition |
| Cerebrovascular disease | | |
| Cerebral atherosclerosis (I65-I67) | Cerebral atherosclerosis (I9_CEREBATHER) | GWAS corresponds to cerebral atherosclerosis (I67.2); broader incident endpoint |
| End-organ complications | | |
| Chronic kidney disease (N18) | Chronic kidney disease (N14_CHRONKIDNEYDIS) | Concordant |
| Renal failure (N17-N19) | Renal failure (N14_RENFAIL) | Concordant |

*Note:* Full GWAS endpoint definitions are available via risteys.finngen.fi

#### Processing GWAS summary statistics

GWAS summary statistics for social isolation, loneliness, MileAge delta, the MMPS and cardiometabolic outcomes were harmonised and quality-controlled using the ‘MungeSumstats’ R package (Murphy, Schilder, & Skene, 2021) (dbSNP build 155). Summary statistics for cardiometabolic outcomes were lifted over from GRCh38 to GRCh37 to match the UK Biobank GWAS. Variants with missing association statistics, non-standard alleles or MAF < 0.01 were removed before processing. Indels were removed, variants not on the reference genome were corrected or excluded, sex-chromosomal and mitochondrial variants were removed, variants that had non-positive standard errors or had a sample size more than five standard deviations above the mean were excluded, duplicate variants were removed and strand-ambiguous palindromic variants were removed. Alleles were aligned to the reference genome, with effect sizes, Z-scores and allele frequencies flipped where alleles were swapped, and variants whose alleles did not match the reference were dropped. Z-scores were computed where missing and outputs standardised to LDSC format.

#### Instrument selection and proxy SNPs

Independent instrumental variables (IVs) were selected from GWAS summary statistics, restricted to variants in the European subset ($N = 503$) of the 1000 Genomes Project phase 3 reference panel (Auton et al., 2015) with a minor allele frequency (MAF) > 0.01. The same reference panel is used by the MRC IEU OpenGWAS database (Elsworth et al., 2020) (http://fileserve.mrcieu.ac.uk/ld/1kg.v3.tgz). Variants were LD-clumped ($r^2 \leq 0.001$ within 10,000 kb of the lead variants) in PLINK (v1.9) using the ‘ieugwasr’ R package (v.0.1.4). Clumping was first performed at $p \leq 5 \times 10^{-8}$; if fewer than five IVs were retained, a less stringent threshold of $p \leq 5 \times 10^{-6}$ was used for IV selection. Proxy lookups were performed with snappy (v.1.0; https://gitlab.com/richards-lab/vince.forgetta/snappy). Where exposure SNPs were absent for the outcome, proxy SNPs in high LD ($r^2 \geq 0.8$) were identified using the 1000 Genomes European reference panel and substituted, choosing only from variants present in both the exposure and outcome GWAS. Proxy IVs were selected using the highest $r^2$ value and closest genomic position. Exposure and outcome were harmonised to the same effect allele using the ‘TwoSampleMR’ R package; strand-ambiguous palindromic variants had already been removed during processing of the summary statistics. Instrument strength was assessed via $F$-statistic ($\beta_{\text{exposure}}^2/SE_{\text{exposure}}^2$) and weak instruments ($F < 10$) were excluded. Analyses with fewer than five instruments after all filters were skipped.

#### Mendelian randomisation analyses

Mendelian randomisation (MR) was performed using the ‘TwoSampleMR’ package in R (Hemani et al., 2018). We evaluated: (a) loneliness and isolation → MileAge delta and loneliness and isolation → MMPS, (b) MileAge delta → cardiometabolic outcomes and MMPS → cardiometabolic outcomes and (c) loneliness and isolation → cardiometabolic outcomes. Causal effects were estimated using inverse variance weighted MR (IVW-MR) with multiplicative random effects (Burgess, Butterworth, & Thompson, 2013) as the primary method. To assess the robustness of these analyses to violations of the pleiotropy assumption and instrument validity, we repeated these analyses using complementary MR methods that assume a majority (weighted median) (Bowden, Davey Smith, Haycock, & Burgess, 2016) or a plurality (weighted mode) (Hartwig, Davey Smith, & Bowden, 2017) of valid instruments. We also used MR-Egger (Bowden, Davey Smith, & Burgess, 2015), which provides consistent causal estimates even if all instruments are invalid as long as pleiotropic effects are independent of the variant-exposure associations (the InSIDE assumption). Sensitivity analyses included Cochran’s Q heterogeneity test, MR-Egger intercept tests for directional pleiotropy and leave-one-out analyses. In leave-one-out analyses, each instrument was removed in turn and the IVW-MR analysis repeated; the influence of individual instruments was summarised as the maximum absolute deviation of the leave-one-out estimates from the overall IVW-MR estimate, which is also reported as a percentage of the overall estimate for paths b and c. Diagnostic statistics reported include mean, minimum and maximum *F*-statistics and the number of SNPs retained after harmonisation and filtering. *P*-values for the IVW-MR estimates were adjusted for multiple testing using the Benjamini-Hochberg procedure within each path (path a: across exposures, separately for each mediator; paths b and c: across cardiometabolic outcomes, separately for each exposure); estimates from the sensitivity estimators and the heterogeneity and pleiotropy diagnostics are reported without correction. Two-step mediation was estimated for all outcomes with at least nominally significant total effects (path c), irrespective of the statistical significance of paths a and b. The proportion mediated was computed from IVW-MR estimates of paths a (exposure → mediator), b (mediator → outcome) and c (exposure → outcome), with standard errors obtained by the delta method and Wald tests used for statistical significance. MR analyses of metabolomic ageing on cardiometabolic outcomes were also repeated after excluding instruments within the *APOE* (chromosome 19: 44.4-46.5 Mb, GRCh37) and *FADS1*/*FADS2* (chromosome 11: 60.5-62.7 Mb) regions, separately and jointly.

### Sample flowchart MileAge delta

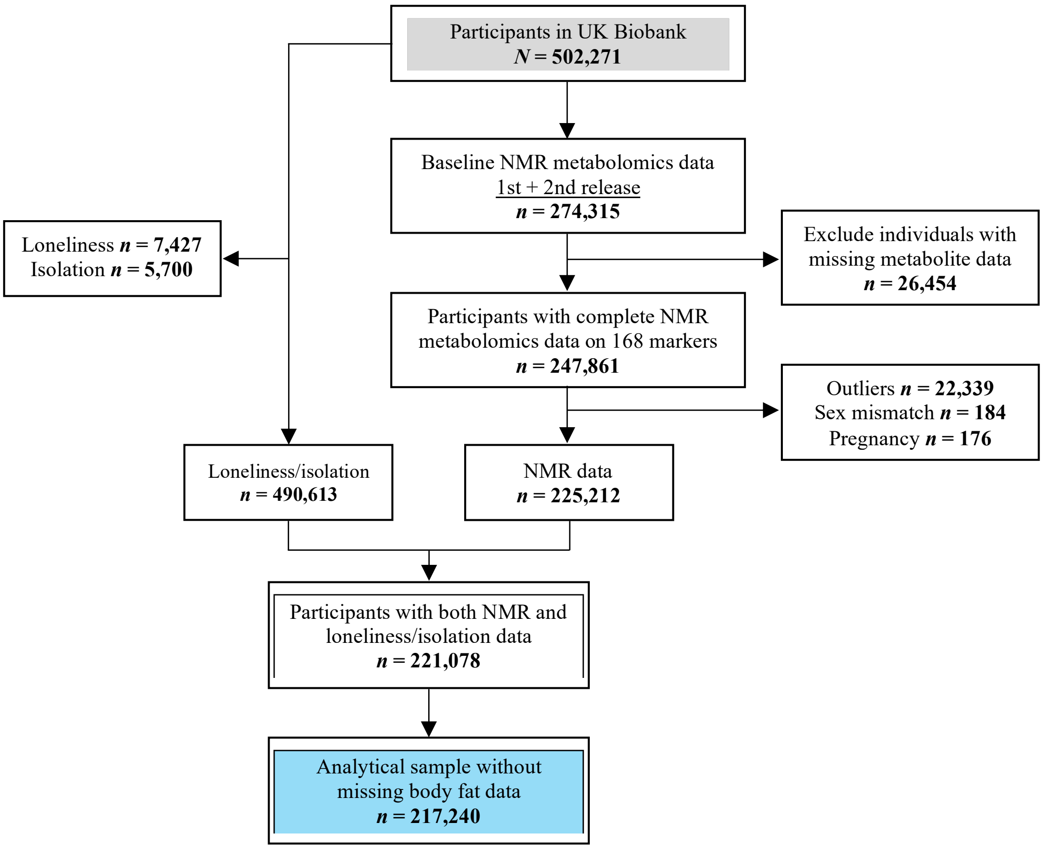



**Figure S1.** Study sample flowchart for primary analysis of MileAge delta. Outliers were defined as metabolite values 4×IQR above or below the median. NMR = nuclear magnetic resonance; IQR = interquartile range.

### Sample flowchart MMPS

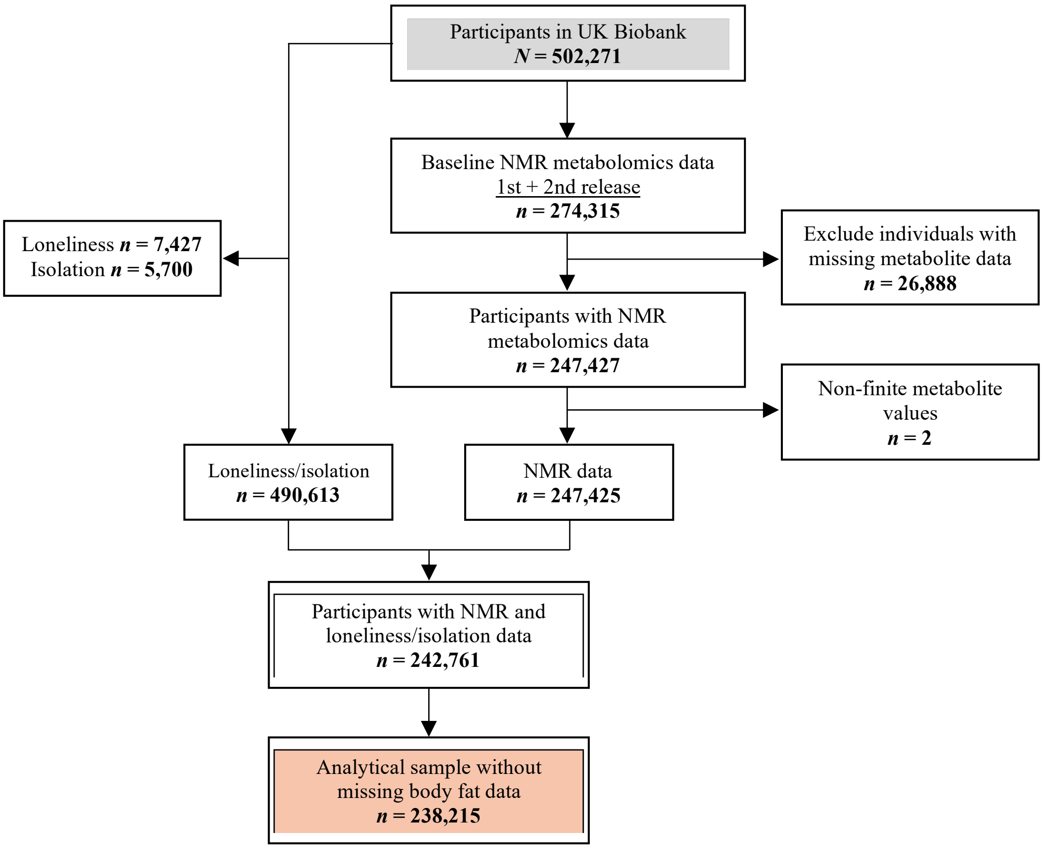


**Figure S2.** Study sample flowchart for primary analysis of the MMPS. NMR = nuclear magnetic resonance.

### Associations MileAge delta

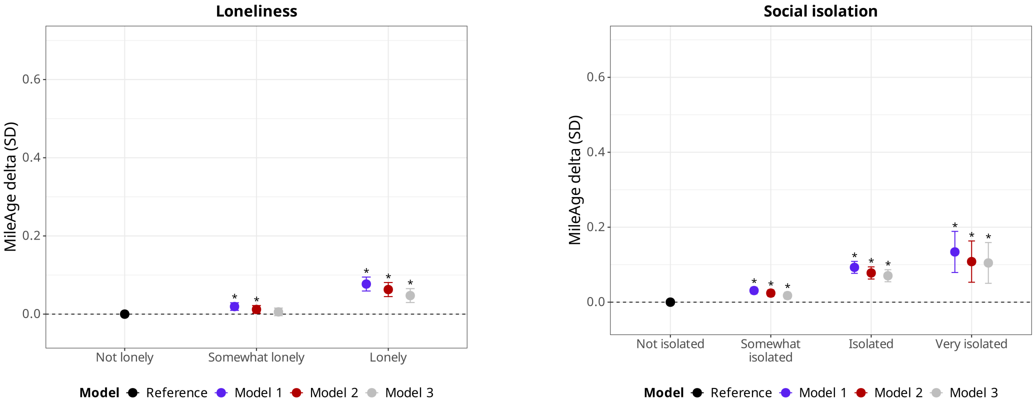


**Figure S3.** MileAge delta and ordinal measures of loneliness and isolation. Associations between MileAge delta and ordinal definitions of loneliness (not lonely, somewhat lonely, lonely) and social isolation (not isolated, somewhat isolated, isolated, very isolated). Estimates shown are ordinary least squares regression beta coefficients (in SD units) and 95% confidence intervals. SD = standard deviation. Model 1–adjusted for chronological age and sex; Model 2–adjusted for chronological age, sex, ethnicity, highest educational/professional qualification, annual gross household income and Townsend deprivation index; Model 3–adjusted for chronological age, sex, ethnicity, highest educational/professional qualification, annual gross household income, Townsend deprivation index and body fat percentage. Asterisks indicate statistically significant associations, after correcting *p*-values for multiple testing using the Benjamini-Hochberg procedure. Sample sizes are reported in Table 1.

### Associations MMPS

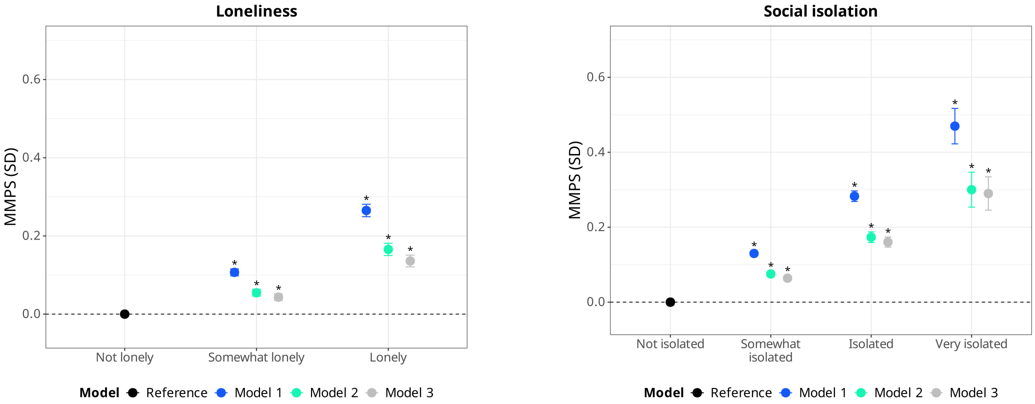


**Figure S4.** MMPS and ordinal measures of loneliness and isolation. Associations between the MMPS and ordinal definitions of loneliness (not lonely, somewhat lonely, lonely) and social isolation (not isolated, somewhat isolated, isolated, very isolated). Estimates shown are ordinary least squares regression beta coefficients (in SD units) and 95% confidence intervals. SD = standard deviation. Model 1–adjusted for chronological age and sex; Model 2–adjusted for chronological age, sex, ethnicity, highest educational/professional qualification, annual gross household income and Townsend deprivation index; Model 3–adjusted for chronological age, sex, ethnicity, highest educational/professional qualification, annual gross household income, Townsend deprivation index and body fat percentage. Asterisks indicate statistically significant associations, after correcting *p*-values for multiple testing using the Benjamini-Hochberg procedure. Sample sizes are reported in Table 2.

### Sample characteristics MileAge delta by sex

**Table S4.** MileAge delta analytical sample characteristics by sex

| | Stratified sample | | |
|---|---|---|---|
| | Female ($N$=117,587) | Male ($N$=99,653) | Full sample ($N$=217,240) |
| MileAge delta, mean (SD) | 0.18 (3.77) | -0.23 (3.74) | -0.01 (3.76) |
| Age, mean (SD) | 56.80 (7.99) | 57.13 (8.21) | 56.95 (8.10) |
| Ethnicity | | | |
| White | 112052 (95.3%) | 94705 (95.0%) | 206757 (95.2%) |
| Mixed | 718 (0.6%) | 477 (0.5%) | 1195 (0.6%) |
| Black | 1691 (1.4%) | 1222 (1.2%) | 2913 (1.3%) |
| Asian | 1557 (1.3%) | 1896 (1.9%) | 3453 (1.6%) |
| Chinese | 355 (0.3%) | 226 (0.2%) | 581 (0.3%) |
| Other | 934 (0.8%) | 745 (0.7%) | 1679 (0.8%) |
| Missing[1] | 280 (0.2%) | 382 (0.4%) | 662 (0.3%) |
| Highest qualification | | | |
| None | 19966 (17.0%) | 16688 (16.7%) | 36654 (16.9%) |
| O levels/GCSEs/CSEs | 34458 (29.3%) | 24402 (24.5%) | 58860 (27.1%) |
| A levels/NVQ/HND/HNC[2] | 25941 (22.1%) | 23971 (24.1%) | 49912 (23.0%) |
| Degree | 36239 (30.8%) | 33638 (33.8%) | 69877 (32.2%) |
| Missing[1] | 983 (0.8%) | 954 (1.0%) | 1937 (0.9%) |
| Household income[3] | | | |
| Very low | 24214 (20.6%) | 17594 (17.7%) | 41808 (19.2%) |
| Low | 26188 (22.3%) | 22092 (22.2%) | 48280 (22.2%) |
| Medium | 24863 (21.1%) | 24431 (24.5%) | 49294 (22.7%) |
| High | 18002 (15.3%) | 20073 (20.1%) | 38075 (17.5%) |
| Very high | 4383 (3.7%) | 5265 (5.3%) | 9648 (4.4%) |
| Missing[1] | 19937 (17.0%) | 10198 (10.2%) | 30135 (13.9%) |
| Loneliness | | | |
| 0 (not lonely) | 81839 (69.6%) | 68347 (68.6%) | 150186 (69.1%) |
| 1 | 28846 (24.5%) | 25110 (25.2%) | 53956 (24.8%) |
| 2 | 6902 (5.9%) | 6196 (6.2%) | 13098 (6.0%) |
| Isolation | | | |
| 0 (not isolated) | 62695 (53.3%) | 53861 (54.0%) | 116556 (53.7%) |
| 1 | 45245 (38.5%) | 36833 (37.0%) | 82078 (37.8%) |
| 2 | 9196 (7.8%) | 8123 (8.2%) | 17319 (8.0%) |
| 3 | 451 (0.4%) | 836 (0.8%) | 1287 (0.6%) |
| Loneliness and isolation | | | |
| Neither | 102363 (87.1%) | 86031 (86.3%) | 188394 (86.7%) |
| Lonely | 5577 (4.7%) | 4663 (4.7%) | 10240 (4.7%) |
| Isolated | 8322 (7.1%) | 7426 (7.5%) | 15748 (7.2%) |
| Both | 1325 (1.1%) | 1533 (1.5%) | 2858 (1.3%) |
| Townsend deprivation | | | |
| Q1 | 24308 (20.7%) | 21299 (21.4%) | 45607 (21.0%) |
| Q2 | 24473 (20.8%) | 20773 (20.8%) | 45246 (20.8%) |
| Q3 | 24045 (20.4%) | 19728 (19.8%) | 43773 (20.1%) |
| Q4 | 23177 (19.7%) | 19170 (19.2%) | 42347 (19.5%) |
| Q5 | 21448 (18.2%) | 18553 (18.6%) | 40001 (18.4%) |
| Missing[1] | 136 (0.1%) | 130 (0.1%) | 266 (0.1%) |
| Body fat %, mean (SD) | 36.68 (6.82) | 25.22 (5.73) | 31.42 (8.54) |

*Note:* Numbers shown are counts and percentages unless indicated otherwise. SD = standard deviation. GCSEs = general certificate of secondary education; CSE = certificate of secondary education; NVQ = national vocational qualification; HND = higher national diploma; HNC = higher national certificate. [1] Missing data may also include “do not know” or “prefer not to answer”. [2]Also includes 'other professional qualifications'. [3] Annual household income groups: very low (<£18,000), low (£18,000–£30,999), middle (£31,000–£51,999), high (£52,000–£100,000) and very high (>£100,000).

### Sample characteristics MMPS by sex

**Table S5.** MMPS analytical sample characteristics by sex

| | Stratified sample | | |
|---|---|---|---|
| | Female (*N*=128,762) | Male (*N*=109,453) | Full sample (*N*=238,215) |
| MMPS, mean (SD) | -0.14 (0.96) | 0.13 (1.01) | -0.01 (0.99) |
| Age, mean (SD) | 56.88 (7.98) | 57.27 (8.19) | 57.06 (8.08) |
| Ethnicity | | | |
| White | 122662 (95.3%) | 103945 (95.0%) | 226607 (95.1%) |
| Mixed | 779 (0.6%) | 515 (0.5%) | 1294 (0.5%) |
| Black | 1848 (1.4%) | 1347 (1.2%) | 3195 (1.3%) |
| Asian | 1731 (1.3%) | 2146 (2.0%) | 3877 (1.6%) |
| Chinese | 398 (0.3%) | 255 (0.2%) | 653 (0.3%) |
| Other | 1035 (0.8%) | 820 (0.7%) | 1855 (0.8%) |
| Missing[1] | 309 (0.2%) | 425 (0.4%) | 734 (0.3%) |
| Highest qualification | | | |
| None | 22044 (17.1%) | 18861 (17.2%) | 40905 (17.2%) |
| O levels/GCSEs/CSEs | 37563 (29.2%) | 26692 (24.4%) | 64255 (27.0%) |
| A levels/NVQ/HND/HNC[2] | 28333 (22.0%) | 26265 (24.0%) | 54598 (22.9%) |
| Degree | 39738 (30.9%) | 36585 (33.4%) | 76323 (32.0%) |
| Missing[1] | 1084 (0.8%) | 1050 (1.0%) | 2134 (0.9%) |
| Household income[3] | | | |
| Very low | 26666 (20.7%) | 19998 (18.3%) | 46664 (19.6%) |
| Low | 28652 (22.3%) | 24319 (22.2%) | 52971 (22.2%) |
| Medium | 27082 (21.0%) | 26473 (24.2%) | 53555 (22.5%) |
| High | 19619 (15.2%) | 21653 (19.8%) | 41272 (17.3%) |
| Very high | 4826 (3.7%) | 5658 (5.2%) | 10484 (4.4%) |
| Missing[1] | 21917 (17.0%) | 11352 (10.4%) | 33269 (14.0%) |
| Loneliness | | | |
| 0 (not lonely) | 89484 (69.5%) | 74769 (68.3%) | 164253 (69.0%) |
| 1 | 31672 (24.6%) | 27732 (25.3%) | 59404 (24.9%) |
| 2 | 7606 (5.9%) | 6952 (6.4%) | 14558 (6.1%) |
| Isolation | | | |
| 0 (not isolated) | 68218 (53.0%) | 58797 (53.7%) | 127015 (53.3%) |
| 1 | 49736 (38.6%) | 40496 (37.0%) | 90232 (37.9%) |
| 2 | 10276 (8.0%) | 9169 (8.4%) | 19445 (8.2%) |
| 3 | 532 (0.4%) | 991 (0.9%) | 1523 (0.6%) |
| Loneliness and isolation | | | |
| Neither | 111836 (86.9%) | 94109 (86.0%) | 205945 (86.5%) |
| Lonely | 6118 (4.8%) | 5184 (4.7%) | 11302 (4.7%) |
| Isolated | 9320 (7.2%) | 8392 (7.7%) | 17712 (7.4%) |
| Both | 1488 (1.2%) | 1768 (1.6%) | 3256 (1.4%) |
| Townsend deprivation | | | |
| Q1 | 26468 (20.6%) | 23135 (21.1%) | 49603 (20.8%) |
| Q2 | 26685 (20.7%) | 22515 (20.6%) | 49200 (20.7%) |
| Q3 | 26226 (20.4%) | 21550 (19.7%) | 47776 (20.1%) |
| Q4 | 25491 (19.8%) | 21147 (19.3%) | 46638 (19.6%) |
| Q5 | 23742 (18.4%) | 20969 (19.2%) | 44711 (18.8%) |
| Missing[1] | 150 (0.1%) | 137 (0.1%) | 287 (0.1%) |
| Body fat %, mean (SD) | 36.65 (6.87) | 25.31 (5.79) | 31.44 (8.54) |

*Note:* Numbers shown are counts and percentages unless indicated otherwise. SD = standard deviation. GCSEs = general certificate of secondary education; CSE = certificate of secondary education; NVQ = national vocational qualification; HND = higher national diploma; HNC = higher national certificate. [1] Missing data may also include “do not know” or “prefer not to answer”. [2]Also includes 'other professional qualifications'. [3] Annual household income groups: very low (<£18,000), low (£18,000–£30,999), middle (£31,000–£51,999), high (£52,000–£100,000) and very high (>£100,000).

### Sample characteristics MileAge delta by age group

**Table S6.** MileAge delta analytical sample characteristics by age group

| | Stratified sample | | |
|---|---|---|---|
| | < 65 years<br>(*N*=176,456) | ≥ 65 years<br>(*N*=40,784) | Full sample<br>(*N*=217,240) |
| MileAge delta, mean (SD) | 0.03 (3.83) | -0.19 (3.48) | -0.01 (3.76) |
| Age, mean (SD) | 54.54 (7.01) | 67.39 (1.49) | 56.95 (8.10) |
| Sex | | | |
| Female | 97028 (55.0%) | 20559 (50.4%) | 117587 (54.1%) |
| Male | 79428 (45.0%) | 20225 (49.6%) | 99653 (45.9%) |
| Ethnicity | | | |
| White | 167079 (94.7%) | 39678 (97.3%) | 206757 (95.2%) |
| Mixed | 1085 (0.6%) | 110 (0.3%) | 1195 (0.6%) |
| Black | 2626 (1.5%) | 287 (0.7%) | 2913 (1.3%) |
| Asian | 3050 (1.7%) | 403 (1.0%) | 3453 (1.6%) |
| Chinese | 548 (0.3%) | 33 (0.1%) | 581 (0.3%) |
| Other | 1555 (0.9%) | 124 (0.3%) | 1679 (0.8%) |
| Missing[1] | 513 (0.3%) | 149 (0.4%) | 662 (0.3%) |
| Highest qualification | | | |
| None | 23537 (13.3%) | 13117 (32.2%) | 36654 (16.9%) |
| O levels/GCSEs/CSEs | 49867 (28.3%) | 8993 (22.1%) | 58860 (27.1%) |
| A levels/NVQ/HND/HNC[2] | 40991 (23.2%) | 8921 (21.9%) | 49912 (23.0%) |
| Degree | 60708 (34.4%) | 9169 (22.5%) | 69877 (32.2%) |
| Missing[1] | 1353 (0.8%) | 584 (1.4%) | 1937 (0.9%) |
| Household income[3] | | | |
| Very low | 28465 (16.1%) | 13343 (32.7%) | 41808 (19.2%) |
| Low | 37098 (21.0%) | 11182 (27.4%) | 48280 (22.2%) |
| Medium | 43859 (24.9%) | 5435 (13.3%) | 49294 (22.7%) |
| High | 36074 (20.4%) | 2001 (4.9%) | 38075 (17.5%) |
| Very high | 9202 (5.2%) | 446 (1.1%) | 9648 (4.4%) |
| Missing[1] | 21758 (12.3%) | 8377 (20.5%) | 30135 (13.9%) |
| Loneliness | | | |
| 0 (not lonely) | 121884 (69.1%) | 28302 (69.4%) | 150186 (69.1%) |
| 1 | 43605 (24.7%) | 10351 (25.4%) | 53956 (24.8%) |
| 2 | 10967 (6.2%) | 2131 (5.2%) | 13098 (6.0%) |
| Isolation | | | |
| 0 (not isolated) | 94189 (53.4%) | 22367 (54.8%) | 116556 (53.7%) |
| 1 | 66957 (37.9%) | 15121 (37.1%) | 82078 (37.8%) |
| 2 | 14259 (8.1%) | 3060 (7.5%) | 17319 (8.0%) |
| 3 | 1051 (0.6%) | 236 (0.6%) | 1287 (0.6%) |
| Loneliness and isolation | | | |
| Neither | 152565 (86.5%) | 35829 (87.9%) | 188394 (86.7%) |
| Lonely | 8581 (4.9%) | 1659 (4.1%) | 10240 (4.7%) |
| Isolated | 12924 (7.3%) | 2824 (6.9%) | 15748 (7.2%) |
| Both | 2386 (1.4%) | 472 (1.2%) | 2858 (1.3%) |
| Townsend deprivation | | | |
| Q1 | 36622 (20.8%) | 8985 (22.0%) | 45607 (21.0%) |
| Q2 | 36131 (20.5%) | 9115 (22.3%) | 45246 (20.8%) |
| Q3 | 35076 (19.9%) | 8697 (21.3%) | 43773 (20.1%) |
| Q4 | 34899 (19.8%) | 7448 (18.3%) | 42347 (19.5%) |
| Q5 | 33493 (19.0%) | 6508 (16.0%) | 40001 (18.4%) |
| Missing[1] | 235 (0.1%) | 31 (0.1%) | 266 (0.1%) |
| Body fat %, mean (SD) | 31.23 (8.61) | 32.24 (8.16) | 31.42 (8.54) |

*Note:* Numbers shown are counts and percentages unless indicated otherwise. SD = standard deviation. GCSEs = general certificate of secondary education; CSE = certificate of secondary education; NVQ = national vocational qualification; HND = higher national diploma; HNC = higher national certificate. [1] Missing data may also include “do not know” or “prefer not to answer”. [2]Also includes 'other professional qualifications'. [3] Annual household income groups: very low (<£18,000), low (£18,000–£30,999), middle (£31,000–£51,999), high (£52,000–£100,000) and very high (>£100,000).

### Sample characteristics MMPS by age group

**Table S7.** MMPS analytical sample characteristics by age group

| | Stratified sample | | |
|---|---|---|---|
| | < 65 years (*N*=192,705) | ≥ 65 years (*N*=45,510) | Full sample (*N*=238,215) |
| MMPS, mean (SD) | -0.12 (0.96) | 0.43 (0.98) | -0.01 (0.99) |
| Age, mean (SD) | 54.62 (6.99) | 67.40 (1.49) | 57.06 (8.08) |
| Sex | | | |
| Female | 105943 (55.0%) | 22819 (50.1%) | 128762 (54.1%) |
| Male | 86762 (45.0%) | 22691 (49.9%) | 109453 (45.9%) |
| Ethnicity | | | |
| White | 182353 (94.6%) | 44254 (97.2%) | 226607 (95.1%) |
| Mixed | 1169 (0.6%) | 125 (0.3%) | 1294 (0.5%) |
| Black | 2871 (1.5%) | 324 (0.7%) | 3195 (1.3%) |
| Asian | 3416 (1.8%) | 461 (1.0%) | 3877 (1.6%) |
| Chinese | 611 (0.3%) | 42 (0.1%) | 653 (0.3%) |
| Other | 1716 (0.9%) | 139 (0.3%) | 1855 (0.8%) |
| Missing[1] | 569 (0.3%) | 165 (0.4%) | 734 (0.3%) |
| Highest qualification | | | |
| None | 26192 (13.6%) | 14713 (32.3%) | 40905 (17.2%) |
| O levels/GCSEs/CSEs | 54284 (28.2%) | 9971 (21.9%) | 64255 (27.0%) |
| A levels/NVQ/HND/HNC[2] | 44675 (23.2%) | 9923 (21.8%) | 54598 (22.9%) |
| Degree | 66067 (34.3%) | 10256 (22.5%) | 76323 (32.0%) |
| Missing[1] | 1487 (0.8%) | 647 (1.4%) | 2134 (0.9%) |
| Household income[3] | | | |
| Very low | 31653 (16.4%) | 15011 (33.0%) | 46664 (19.6%) |
| Low | 40573 (21.1%) | 12398 (27.2%) | 52971 (22.2%) |
| Medium | 47505 (24.7%) | 6050 (13.3%) | 53555 (22.5%) |
| High | 39044 (20.3%) | 2228 (4.9%) | 41272 (17.3%) |
| Very high | 9978 (5.2%) | 506 (1.1%) | 10484 (4.4%) |
| Missing[1] | 23952 (12.4%) | 9317 (20.5%) | 33269 (14.0%) |
| Loneliness | | | |
| Not lonely | 132749 (68.9%) | 31504 (69.2%) | 164253 (69.0%) |
| Somewhat lonely | 47797 (24.8%) | 11607 (25.5%) | 59404 (24.9%) |
| Lonely | 12159 (6.3%) | 2399 (5.3%) | 14558 (6.1%) |
| Isolation | | | |
| Not isolated | 102278 (53.1%) | 24737 (54.4%) | 127015 (53.3%) |
| Somewhat isolated | 73286 (38.0%) | 16946 (37.2%) | 90232 (37.9%) |
| Isolated | 15907 (8.3%) | 3538 (7.8%) | 19445 (8.2%) |
| Very isolated | 1234 (0.6%) | 289 (0.6%) | 1523 (0.6%) |
| Loneliness and isolation | | | |
| Neither | 166104 (86.2%) | 39841 (87.5%) | 205945 (86.5%) |
| Lonely | 9460 (4.9%) | 1842 (4.0%) | 11302 (4.7%) |
| Isolated | 14442 (7.5%) | 3270 (7.2%) | 17712 (7.4%) |
| Both | 2699 (1.4%) | 557 (1.2%) | 3256 (1.4%) |
| Townsend deprivation | | | |
| Q1 | 39679 (20.6%) | 9924 (21.8%) | 49603 (20.8%) |
| Q2 | 39087 (20.3%) | 10113 (22.2%) | 49200 (20.7%) |
| Q3 | 38115 (19.8%) | 9661 (21.2%) | 47776 (20.1%) |
| Q4 | 38274 (19.9%) | 8364 (18.4%) | 46638 (19.6%) |
| Q5 | 37297 (19.4%) | 7414 (16.3%) | 44711 (18.8%) |
| Missing[1] | 253 (0.1%) | 34 (0.1%) | 287 (0.1%) |
| Body fat %, mean (SD) | 31.26 (8.61) | 32.22 (8.17) | 31.44 (8.54) |

*Note:* Numbers shown are counts and percentages unless indicated otherwise. SD = standard deviation. GCSEs = general certificate of secondary education; CSE = certificate of secondary education; NVQ = national vocational qualification; HND = higher national diploma; HNC = higher national certificate. [1] Missing data may also include “do not know” or “prefer not to answer”. [2]Also includes 'other professional qualifications'. [3] Annual household income groups: very low (<£18,000), low (£18,000–£30,999), middle (£31,000–£51,999), high (£52,000–£100,000) and very high (>£100,000).

### Sex-stratified associations MileAge delta

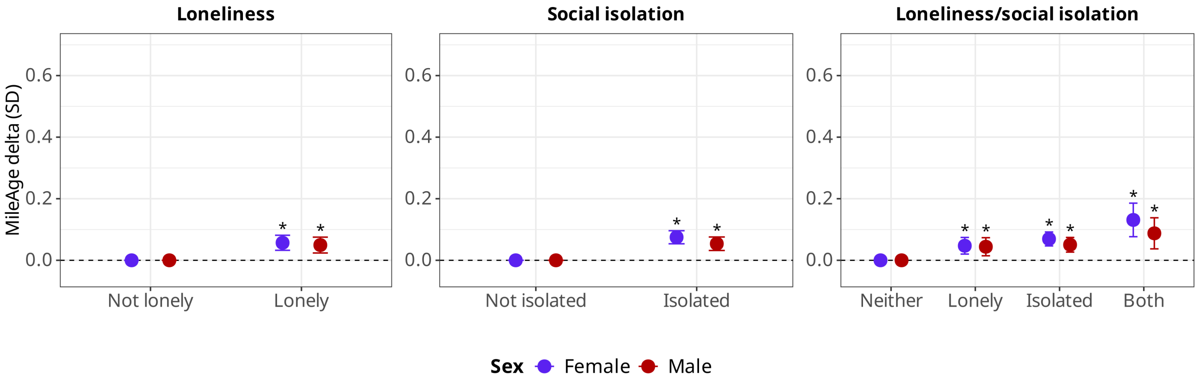


**Figure S5.** Sex-stratified associations between MileAge delta and loneliness, social isolation and their cross-classification. Model 1–adjusted for chronological age; Model 2–adjusted for chronological age, ethnicity, highest educational/professional qualification, annual gross household income and Townsend deprivation index; Model 3–adjusted for chronological age, ethnicity, highest educational/professional qualification, annual gross household income, Townsend deprivation index and body fat percentage. Estimates shown are ordinary least squares regression beta coefficients and 95% confidence intervals. Asterisks indicate statistically significant associations, after correcting $p$-values for multiple testing using the Benjamini-Hochberg procedure. Sample sizes are reported in Table S4. SD = standard deviation.

**Table S8.** Sex-stratified associations of loneliness and isolation with MileAge delta

| | Model 1 (adj. age and sex) | | | | Model 2 (full adjustment) | | | | Model 3 (incl. body fat %) | | | |
|---|---|---|---|---|---|---|---|---|---|---|---|---|
| | $\beta$ | 95% CI | | $p$ | $\beta$ | 95% CI | | $p$ | $\beta$ | 95% CI | | $p$ |
| Female | | | | | | | | | | | | |
| Loneliness | | | | | | | | | | | | |
| No | | | | | | Reference | | | | | | |
| Yes | 0.06 | 0.04 | 0.09 | <0.001 | 0.06 | 0.03 | 0.08 | <0.001 | 0.04 | 0.01 | 0.06 | 0.003 |
| 0 | | | | | | Reference | | | | | | |
| 1 | 0.02 | 0.01 | 0.04 | <0.001 | 0.02 | 0.01 | 0.03 | 0.004 | 0.01 | -0.00 | 0.02 | 0.153 |
| 2 | 0.07 | 0.05 | 0.10 | <0.001 | 0.06 | 0.04 | 0.09 | <0.001 | 0.04 | 0.02 | 0.06 | 0.001 |
| Isolation | | | | | | | | | | | | |
| No | | | | | | Reference | | | | | | |
| Yes | 0.08 | 0.06 | 0.11 | <0.001 | 0.07 | 0.05 | 0.10 | <0.001 | 0.07 | 0.05 | 0.09 | <0.001 |
| 0 | | | | | | Reference | | | | | | |
| 1 | 0.03 | 0.02 | 0.05 | <0.001 | 0.03 | 0.02 | 0.04 | <0.001 | 0.02 | 0.01 | 0.03 | 0.003 |
| 2 | 0.10 | 0.07 | 0.12 | <0.001 | 0.09 | 0.06 | 0.11 | <0.001 | 0.07 | 0.05 | 0.10 | <0.001 |
| 3 | 0.16 | 0.07 | 0.25 | <0.001 | 0.15 | 0.05 | 0.24 | 0.003 | 0.11 | 0.02 | 0.20 | 0.021 |
| Loneliness and isolation | | | | | | | | | | | | |
| Neither | | | | | | Reference | | | | | | |
| Lonely | 0.05 | 0.03 | 0.08 | <0.001 | 0.05 | 0.02 | 0.07 | <0.001 | 0.03 | 0.00 | 0.06 | 0.035 |
| Isolated | 0.08 | 0.06 | 0.10 | <0.001 | 0.07 | 0.05 | 0.09 | <0.001 | 0.06 | 0.04 | 0.08 | <0.001 |
| Both | 0.14 | 0.09 | 0.20 | <0.001 | 0.13 | 0.08 | 0.19 | <0.001 | 0.11 | 0.05 | 0.16 | <0.001 |
| Male | | | | | | | | | | | | |
| Loneliness | | | | | | | | | | | | |
| No | | | | | | Reference | | | | | | |
| Yes | 0.07 | 0.04 | 0.09 | <0.001 | 0.05 | 0.02 | 0.08 | <0.001 | 0.04 | 0.02 | 0.07 | 0.002 |
| 0 | | | | | | Reference | | | | | | |
| 1 | 0.01 | -0.01 | 0.02 | 0.229 | 0.00 | -0.01 | 0.01 | 0.991 | -0.00 | -0.02 | 0.01 | 0.863 |
| 2 | 0.07 | 0.04 | 0.09 | <0.001 | 0.05 | 0.02 | 0.08 | <0.001 | 0.04 | 0.02 | 0.07 | 0.003 |
| Isolation | | | | | | | | | | | | |
| No | | | | | | Reference | | | | | | |
| Yes | 0.07 | 0.05 | 0.09 | <0.001 | 0.05 | 0.03 | 0.08 | <0.001 | 0.05 | 0.03 | 0.08 | <0.001 |
| 0 | | | | | | Reference | | | | | | |
| 1 | 0.02 | 0.01 | 0.04 | 0.001 | 0.01 | 0.00 | 0.03 | 0.044 | 0.01 | -0.00 | 0.03 | 0.075 |
| 2 | 0.08 | 0.05 | 0.10 | <0.001 | 0.06 | 0.03 | 0.08 | <0.001 | 0.06 | 0.03 | 0.08 | <0.001 |
| 3 | 0.12 | 0.05 | 0.19 | 0.001 | 0.08 | 0.01 | 0.15 | 0.023 | 0.10 | 0.03 | 0.16 | 0.007 |
| Loneliness and isolation | | | | | | | | | | | | |
| Neither | | | | | | Reference | | | | | | |
| Lonely | 0.06 | 0.03 | 0.09 | <0.001 | 0.04 | 0.01 | 0.07 | 0.004 | 0.03 | 0.01 | 0.06 | 0.023 |
| Isolated | 0.07 | 0.04 | 0.09 | <0.001 | 0.05 | 0.03 | 0.07 | <0.001 | 0.05 | 0.03 | 0.07 | <0.001 |
| Both | 0.12 | 0.07 | 0.17 | <0.001 | 0.09 | 0.04 | 0.14 | 0.001 | 0.08 | 0.03 | 0.13 | 0.002 |

*Note:* CI = confidence interval. Model 1–adjusted for chronological age; Model 2–adjusted for chronological age, ethnicity, highest educational/professional qualification, annual gross household income and Townsend deprivation index; Model 3–adjusted for chronological age, ethnicity, highest educational/professional qualification, annual gross household income, Townsend deprivation index and body fat percentage. *P*-values shown are corrected for multiple testing using the Benjamini-Hochberg procedure (across all exposures and models, separately in males and females). Shaded cells indicate $p < 0.05$. MileAge delta was standardised to a mean of zero and standard deviation (SD) of one in the full analytical sample; $\beta$ values are in SD units (1 SD = 3.8 years).

### Age-stratified associations MileAge delta

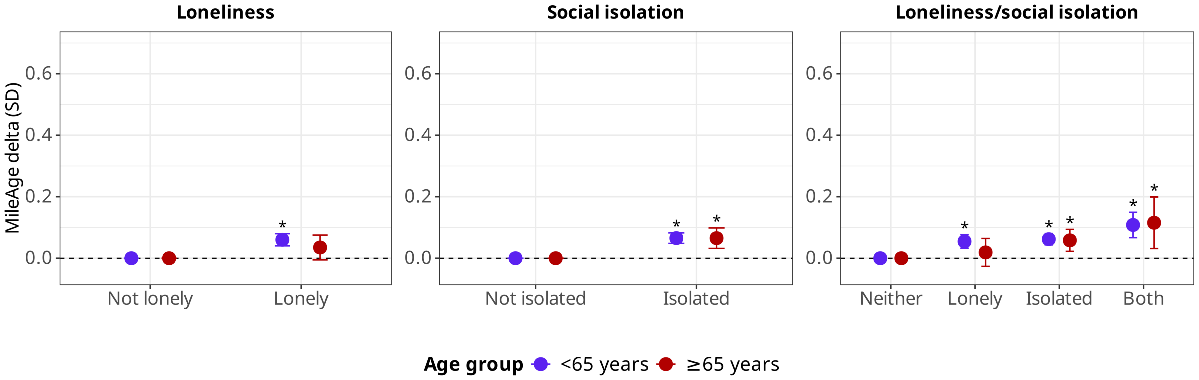


**Figure S6.** Age-stratified associations between MileAge delta and loneliness, social isolation and their cross-classification. Model 1–adjusted for chronological age and sex; Model 2–adjusted for chronological age, sex, ethnicity, highest educational/professional qualification, annual gross household income and Townsend deprivation index; Model 3–adjusted for chronological age, sex, ethnicity, highest educational/professional qualification, annual gross household income, Townsend deprivation index and body fat percentage. Estimates shown are ordinary least squares regression beta coefficients and 95% confidence intervals. Asterisks indicate statistically significant associations, after correcting $p$-values for multiple testing using the Benjamini-Hochberg procedure. Sample sizes are reported in Table S6. SD = standard deviation.

**Table S9.** Age-stratified associations of loneliness and isolation with MileAge delta

| | Model 1 (adj. age and sex) | | | | Model 2 (full adjustment) | | | | Model 3 (incl. body fat %) | | | |
|---|---|---|---|---|---|---|---|---|---|---|---|---|
| | $\beta$ | 95% CI | | $p$ | $\beta$ | 95% CI | | $p$ | $\beta$ | 95% CI | | $p$ |
| < 65 years | | | | | | | | | | | | |
| Loneliness | | | | | | | | | | | | |
| No | Reference | | | | | | | | | | | |
| Yes | 0.08 | 0.06 | 0.10 | <0.001 | 0.06 | 0.04 | 0.08 | <0.001 | 0.04 | 0.03 | 0.06 | <0.001 |
| 0 | Reference | | | | | | | | | | | |
| 1 | 0.02 | 0.01 | 0.03 | <0.001 | 0.01 | 0.00 | 0.02 | 0.028 | 0.00 | -0.01 | 0.02 | 0.417 |
| 2 | 0.08 | 0.06 | 0.10 | <0.001 | 0.06 | 0.04 | 0.08 | <0.001 | 0.05 | 0.03 | 0.07 | <0.001 |
| Isolation | | | | | | | | | | | | |
| No | Reference | | | | | | | | | | | |
| Yes | 0.08 | 0.07 | 0.10 | <0.001 | 0.07 | 0.05 | 0.08 | <0.001 | 0.06 | 0.04 | 0.08 | <0.001 |
| 0 | Reference | | | | | | | | | | | |
| 1 | 0.03 | 0.02 | 0.04 | <0.001 | 0.03 | 0.02 | 0.04 | <0.001 | 0.02 | 0.01 | 0.03 | <0.001 |
| 2 | 0.10 | 0.08 | 0.11 | <0.001 | 0.08 | 0.06 | 0.09 | <0.001 | 0.07 | 0.05 | 0.08 | <0.001 |
| 3 | 0.14 | 0.08 | 0.20 | <0.001 | 0.10 | 0.04 | 0.16 | 0.002 | 0.09 | 0.03 | 0.16 | 0.003 |
| Loneliness and isolation | | | | | | | | | | | | |
| Neither | Reference | | | | | | | | | | | |
| Lonely | 0.07 | 0.05 | 0.09 | <0.001 | 0.05 | 0.03 | 0.08 | <0.001 | 0.04 | 0.02 | 0.06 | <0.001 |
| Isolated | 0.08 | 0.06 | 0.10 | <0.001 | 0.06 | 0.04 | 0.08 | <0.001 | 0.06 | 0.04 | 0.07 | <0.001 |
| Both | 0.14 | 0.10 | 0.18 | <0.001 | 0.11 | 0.07 | 0.15 | <0.001 | 0.09 | 0.05 | 0.13 | <0.001 |
| ≥ 65 years | | | | | | | | | | | | |
| Loneliness | | | | | | | | | | | | |
| No | Reference | | | | | | | | | | | |
| Yes | 0.03 | -0.01 | 0.07 | 0.174 | 0.03 | -0.01 | 0.08 | 0.167 | 0.03 | -0.01 | 0.07 | 0.223 |
| 0 | Reference | | | | | | | | | | | |
| 1 | 0.00 | -0.02 | 0.02 | 0.751 | 0.00 | -0.02 | 0.03 | 0.716 | 0.00 | -0.02 | 0.02 | 0.716 |
| 2 | 0.03 | -0.01 | 0.07 | 0.174 | 0.04 | -0.00 | 0.08 | 0.167 | 0.03 | -0.01 | 0.07 | 0.218 |
| Isolation | | | | | | | | | | | | |
| No | Reference | | | | | | | | | | | |
| Yes | 0.06 | 0.03 | 0.10 | 0.001 | 0.07 | 0.03 | 0.10 | 0.001 | 0.07 | 0.03 | 0.10 | 0.001 |
| 0 | Reference | | | | | | | | | | | |
| 1 | 0.01 | -0.01 | 0.03 | 0.223 | 0.01 | -0.01 | 0.03 | 0.223 | 0.01 | -0.01 | 0.03 | 0.223 |
| 2 | 0.07 | 0.03 | 0.10 | 0.001 | 0.07 | 0.03 | 0.10 | 0.001 | 0.07 | 0.04 | 0.11 | 0.001 |
| 3 | 0.10 | -0.02 | 0.21 | 0.174 | 0.10 | -0.02 | 0.22 | 0.167 | 0.11 | -0.01 | 0.23 | 0.142 |
| Loneliness and isolation | | | | | | | | | | | | |
| Neither | Reference | | | | | | | | | | | |
| Lonely | 0.02 | -0.03 | 0.06 | 0.567 | 0.02 | -0.03 | 0.06 | 0.497 | 0.01 | -0.03 | 0.06 | 0.649 |
| Isolated | 0.06 | 0.02 | 0.09 | 0.007 | 0.06 | 0.02 | 0.09 | 0.005 | 0.06 | 0.03 | 0.10 | 0.003 |
| Both | 0.11 | 0.03 | 0.19 | 0.024 | 0.12 | 0.03 | 0.20 | 0.021 | 0.11 | 0.03 | 0.19 | 0.024 |

*Note:* CI = confidence interval. Model 1–adjusted for chronological age and sex; Model 2–adjusted for chronological age, sex, ethnicity, highest educational/professional qualification, annual gross household income and Townsend deprivation index; Model 3–adjusted for chronological age, sex, ethnicity, highest educational/professional qualification, annual gross household income, Townsend deprivation index and body fat percentage. *P*-values shown are corrected for multiple testing using the Benjamini-Hochberg procedure (across all exposures and models, separately in individuals aged < 65 and ≥ 65 years). Shaded cells indicate $p < 0.05$. MileAge delta was standardised to a mean of zero and standard deviation (SD) of one in the full analytical sample; $\beta$ values are in SD units (1 SD = 3.8 years).

### Cross-product interactions MileAge delta

**Table S10.** Cross-product interactions MileAge delta

| | Model 1 (adj. age and sex) | | | | Model 2 (full adjustment) | | | | Model 3 (incl. body fat %) | | | |
|---|---|---|---|---|---|---|---|---|---|---|---|---|
| | $\beta$ | 95% CI | | $p$ | $\beta$ | 95% CI | | $p$ | $\beta$ | 95% CI | | $p$ |
| Sex | | | | | | | | | | | | |
| Loneliness | | | | | | | | | | | | |
| Yes | 0.014 | -0.021 | 0.049 | 0.767 | 0.011 | -0.024 | 0.046 | 0.769 | 0.027 | -0.007 | 0.062 | 0.767 |
| 1 | -0.016 | -0.036 | 0.004 | 0.767 | -0.016 | -0.035 | 0.004 | 0.767 | -0.004 | -0.023 | 0.015 | 0.836 |
| 2 | 0.010 | -0.026 | 0.045 | 0.776 | 0.007 | -0.029 | 0.043 | 0.836 | 0.026 | -0.009 | 0.062 | 0.767 |
| Isolation | | | | | | | | | | | | |
| Yes | -0.013 | -0.043 | 0.017 | 0.767 | -0.014 | -0.044 | 0.016 | 0.767 | 0.000 | -0.029 | 0.030 | 0.999 |
| 1 | -0.007 | -0.025 | 0.011 | 0.767 | -0.006 | -0.024 | 0.012 | 0.767 | 0.005 | -0.013 | 0.023 | 0.774 |
| 2 | -0.016 | -0.047 | 0.016 | 0.767 | -0.016 | -0.048 | 0.016 | 0.767 | 0.001 | -0.031 | 0.032 | 0.999 |
| 3 | -0.052 | -0.167 | 0.062 | 0.767 | -0.059 | -0.173 | 0.056 | 0.767 | 0.002 | -0.112 | 0.115 | 0.999 |
| Loneliness/isolation | | | | | | | | | | | | |
| Lonely | 0.018 | -0.021 | 0.058 | 0.767 | 0.017 | -0.023 | 0.057 | 0.767 | 0.030 | -0.009 | 0.070 | 0.767 |
| Isolated | -0.012 | -0.044 | 0.021 | 0.767 | -0.013 | -0.046 | 0.019 | 0.767 | -0.000 | -0.032 | 0.032 | 0.999 |
| Both | -0.025 | -0.099 | 0.049 | 0.767 | -0.027 | -0.101 | 0.047 | 0.767 | 0.004 | -0.069 | 0.077 | 0.999 |
| Age (categorical) | | | | | | | | | | | | |
| Loneliness | | | | | | | | | | | | |
| Yes | -0.040 | -0.088 | 0.008 | 0.452 | -0.034 | -0.081 | 0.014 | 0.452 | -0.028 | -0.075 | 0.019 | 0.452 |
| 1 | -0.020 | -0.045 | 0.005 | 0.452 | -0.016 | -0.041 | 0.009 | 0.452 | -0.009 | -0.034 | 0.016 | 0.601 |
| 2 | -0.045 | -0.093 | 0.003 | 0.452 | -0.038 | -0.086 | 0.010 | 0.452 | -0.030 | -0.078 | 0.017 | 0.452 |
| Isolation | | | | | | | | | | | | |
| Yes | -0.023 | -0.062 | 0.016 | 0.452 | -0.020 | -0.060 | 0.019 | 0.468 | -0.013 | -0.052 | 0.026 | 0.601 |
| 1 | -0.017 | -0.040 | 0.005 | 0.452 | -0.018 | -0.041 | 0.004 | 0.452 | -0.012 | -0.034 | 0.011 | 0.468 |
| 2 | -0.029 | -0.070 | 0.013 | 0.452 | -0.027 | -0.069 | 0.015 | 0.452 | -0.017 | -0.058 | 0.024 | 0.595 |
| 3 | -0.056 | -0.198 | 0.085 | 0.595 | -0.046 | -0.188 | 0.095 | 0.601 | -0.035 | -0.175 | 0.105 | 0.668 |
| Loneliness/isolation | | | | | | | | | | | | |
| Lonely | -0.046 | -0.100 | 0.007 | 0.452 | -0.041 | -0.095 | 0.012 | 0.452 | -0.035 | -0.088 | 0.018 | 0.452 |
| Isolated | -0.024 | -0.067 | 0.018 | 0.452 | -0.023 | -0.065 | 0.019 | 0.468 | -0.015 | -0.057 | 0.026 | 0.601 |
| Both | -0.029 | -0.128 | 0.070 | 0.629 | -0.018 | -0.117 | 0.081 | 0.742 | -0.012 | -0.109 | 0.086 | 0.818 |
| Age (continuous) | | | | | | | | | | | | |
| Loneliness | | | | | | | | | | | | |
| Yes | -0.006 | -0.009 | -0.004 | <0.001 | -0.006 | -0.008 | -0.004 | <0.001 | -0.005 | -0.007 | -0.003 | <0.001 |
| 1 | -0.004 | -0.005 | -0.003 | <0.001 | -0.004 | -0.005 | -0.002 | <0.001 | -0.003 | -0.004 | -0.002 | <0.001 |
| 2 | -0.007 | -0.010 | -0.005 | <0.001 | -0.007 | -0.009 | -0.005 | <0.001 | -0.006 | -0.008 | -0.004 | <0.001 |
| Isolation | | | | | | | | | | | | |
| Yes | -0.006 | -0.008 | -0.004 | <0.001 | -0.006 | -0.008 | -0.004 | <0.001 | -0.005 | -0.007 | -0.003 | <0.001 |
| 1 | -0.002 | -0.003 | -0.001 | 0.002 | -0.002 | -0.003 | -0.001 | <0.001 | -0.001 | -0.003 | -0.000 | 0.008 |
| 2 | -0.006 | -0.008 | -0.004 | <0.001 | -0.006 | -0.008 | -0.004 | <0.001 | -0.005 | -0.007 | -0.003 | <0.001 |
| 3 | -0.017 | -0.024 | -0.010 | <0.001 | -0.017 | -0.024 | -0.009 | <0.001 | -0.015 | -0.022 | -0.008 | <0.001 |
| Loneliness/isolation | | | | | | | | | | | | |
| Lonely | -0.006 | -0.009 | -0.004 | <0.001 | -0.006 | -0.008 | -0.003 | <0.001 | -0.005 | -0.007 | -0.003 | <0.001 |
| Isolated | -0.005 | -0.008 | -0.003 | <0.001 | -0.005 | -0.007 | -0.003 | <0.001 | -0.005 | -0.007 | -0.003 | <0.001 |
| Both | -0.009 | -0.014 | -0.004 | <0.001 | -0.009 | -0.013 | -0.004 | <0.001 | -0.008 | -0.013 | -0.003 | 0.001 |

*Note:* CI = confidence interval. Model 1–adjusted for chronological age and sex (if applicable); Model 2–adjusted for chronological age, sex (if applicable), ethnicity, highest educational/professional qualification, annual gross household income and Townsend deprivation index; Model 3–adjusted for chronological age, sex (if applicable), ethnicity, highest educational/professional qualification, annual gross household income, Townsend deprivation index and body fat percentage. *P*-values shown are corrected for multiple testing using the Benjamini-Hochberg procedure (across all exposures and models, separately for sex, age [categorical] and age [continuous]). Shaded cells indicate $p < 0.05$. MileAge delta was standardised to a mean of zero and standard deviation (SD) of one; $\beta$ values are in SD units (1 SD = 3.8 years).

### Sex-stratified associations MMPS

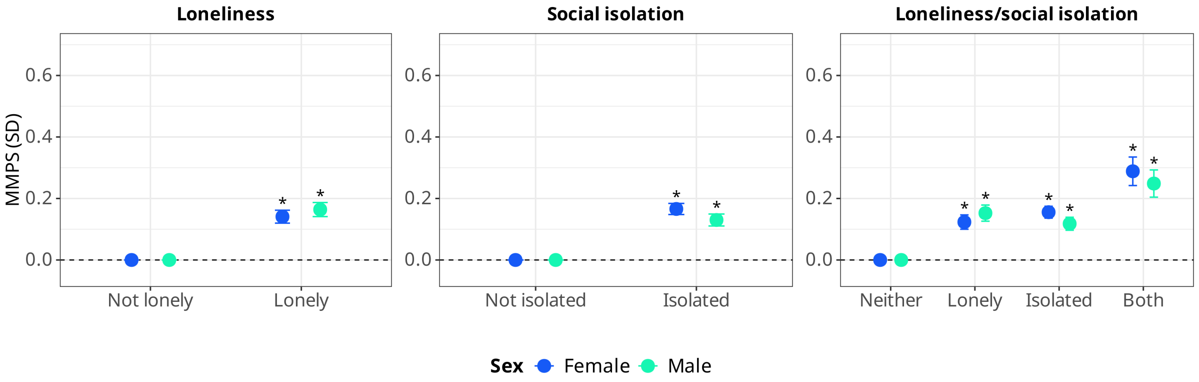


**Figure S7.** Sex-stratified associations between the MMPS and loneliness, social isolation and their cross-classification. Model 1–adjusted for chronological age; Model 2–adjusted for chronological age, ethnicity, highest educational/professional qualification, annual gross household income and Townsend deprivation index; Model 3–adjusted for chronological age, ethnicity, highest educational/professional qualification, annual gross household income, Townsend deprivation index and body fat percentage. Estimates shown are ordinary least squares regression beta coefficients and 95% confidence intervals. Asterisks indicate statistically significant associations, after correcting $p$-values for multiple testing using the Benjamini-Hochberg procedure. Sample sizes are reported in Table S5. SD = standard deviation.

**Table S11.** Sex-stratified associations of loneliness and isolation with the MMPS

| | Model 1 (adj. age and sex) | | | | Model 2 (full adjustment) | | | | Model 3 (incl. body fat %) | | | |
|---|---|---|---|---|---|---|---|---|---|---|---|---|
| | $\beta$ | 95% CI | | $p$ | $\beta$ | 95% CI | | $p$ | $\beta$ | 95% CI | | $p$ |
| Female | | | | | | | | | | | | |
| Loneliness | | | | | | | | | | | | |
| No | | | | | | Reference | | | | | | |
| Yes | 0.22 | 0.19 | 0.24 | <0.001 | 0.14 | 0.12 | 0.16 | <0.001 | 0.11 | 0.09 | 0.13 | <0.001 |
| 0 | | | | | | Reference | | | | | | |
| 1 | 0.11 | 0.10 | 0.12 | <0.001 | 0.06 | 0.05 | 0.07 | <0.001 | 0.04 | 0.03 | 0.05 | <0.001 |
| 2 | 0.25 | 0.22 | 0.27 | <0.001 | 0.16 | 0.14 | 0.18 | <0.001 | 0.12 | 0.10 | 0.14 | <0.001 |
| Isolation | | | | | | | | | | | | |
| No | | | | | | Reference | | | | | | |
| Yes | 0.25 | 0.24 | 0.27 | <0.001 | 0.17 | 0.15 | 0.18 | <0.001 | 0.15 | 0.14 | 0.17 | <0.001 |
| 0 | | | | | | Reference | | | | | | |
| 1 | 0.14 | 0.13 | 0.15 | <0.001 | 0.09 | 0.08 | 0.10 | <0.001 | 0.07 | 0.06 | 0.08 | <0.001 |
| 2 | 0.30 | 0.28 | 0.32 | <0.001 | 0.20 | 0.18 | 0.22 | <0.001 | 0.18 | 0.16 | 0.20 | <0.001 |
| 3 | 0.52 | 0.44 | 0.60 | <0.001 | 0.38 | 0.30 | 0.46 | <0.001 | 0.32 | 0.24 | 0.39 | <0.001 |
| Loneliness and isolation | | | | | | | | | | | | |
| Neither | | | | | | Reference | | | | | | |
| Lonely | 0.19 | 0.16 | 0.21 | <0.001 | 0.12 | 0.10 | 0.15 | <0.001 | 0.09 | 0.07 | 0.11 | <0.001 |
| Isolated | 0.24 | 0.22 | 0.26 | <0.001 | 0.16 | 0.14 | 0.17 | <0.001 | 0.15 | 0.13 | 0.16 | <0.001 |
| Both | 0.43 | 0.38 | 0.48 | <0.001 | 0.29 | 0.24 | 0.33 | <0.001 | 0.25 | 0.20 | 0.29 | <0.001 |
| Male | | | | | | | | | | | | |
| Loneliness | | | | | | | | | | | | |
| No | | | | | | Reference | | | | | | |
| Yes | 0.27 | 0.24 | 0.29 | <0.001 | 0.16 | 0.14 | 0.19 | <0.001 | 0.14 | 0.12 | 0.17 | <0.001 |
| 0 | | | | | | Reference | | | | | | |
| 1 | 0.10 | 0.09 | 0.12 | <0.001 | 0.05 | 0.04 | 0.06 | <0.001 | 0.05 | 0.03 | 0.06 | <0.001 |
| 2 | 0.29 | 0.27 | 0.32 | <0.001 | 0.18 | 0.16 | 0.20 | <0.001 | 0.16 | 0.14 | 0.18 | <0.001 |
| Isolation | | | | | | | | | | | | |
| No | | | | | | Reference | | | | | | |
| Yes | 0.23 | 0.22 | 0.25 | <0.001 | 0.13 | 0.11 | 0.15 | <0.001 | 0.13 | 0.11 | 0.15 | <0.001 |
| 0 | | | | | | Reference | | | | | | |
| 1 | 0.12 | 0.11 | 0.13 | <0.001 | 0.06 | 0.05 | 0.07 | <0.001 | 0.06 | 0.05 | 0.07 | <0.001 |
| 2 | 0.27 | 0.24 | 0.29 | <0.001 | 0.15 | 0.13 | 0.17 | <0.001 | 0.14 | 0.12 | 0.16 | <0.001 |
| 3 | 0.44 | 0.38 | 0.50 | <0.001 | 0.24 | 0.19 | 0.30 | <0.001 | 0.27 | 0.21 | 0.32 | <0.001 |
| Loneliness and isolation | | | | | | | | | | | | |
| Neither | | | | | | Reference | | | | | | |
| Lonely | 0.24 | 0.21 | 0.26 | <0.001 | 0.15 | 0.13 | 0.18 | <0.001 | 0.13 | 0.11 | 0.16 | <0.001 |
| Isolated | 0.21 | 0.19 | 0.23 | <0.001 | 0.12 | 0.10 | 0.14 | <0.001 | 0.12 | 0.10 | 0.14 | <0.001 |
| Both | 0.42 | 0.37 | 0.46 | <0.001 | 0.25 | 0.20 | 0.29 | <0.001 | 0.23 | 0.19 | 0.28 | <0.001 |

*Note:* CI = confidence interval. Model 1–adjusted for chronological age; Model 2–adjusted for chronological age, ethnicity, highest educational/professional qualification, annual gross household income and Townsend deprivation index; Model 3–adjusted for chronological age, ethnicity, highest educational/professional qualification, annual gross household income, Townsend deprivation index and body fat percentage. *P*-values shown are corrected for multiple testing using the Benjamini-Hochberg procedure (across all exposures and models, separately in males and females). Shaded cells indicate $p < 0.05$.

### Age-stratified associations MMPS

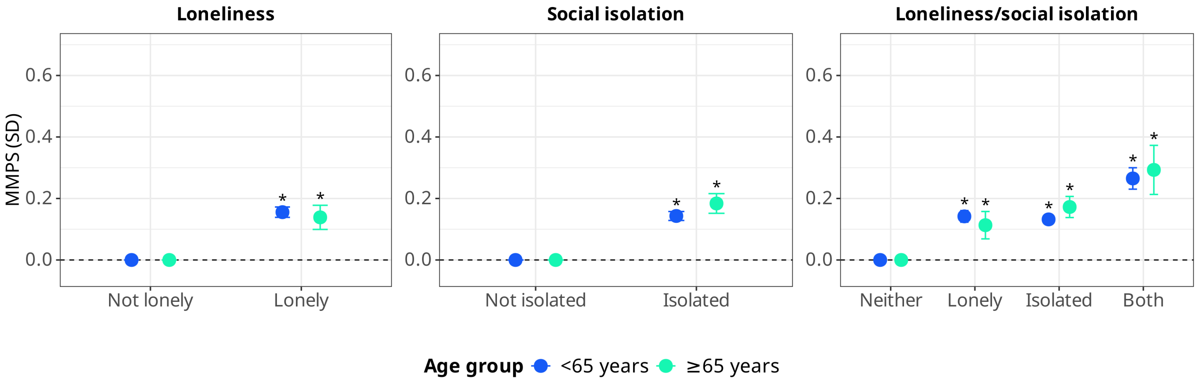


**Figure S8.** Age-stratified associations between the MMPS and loneliness, social isolation and their cross-classification. Model 1–adjusted for chronological age and sex; Model 2–adjusted for chronological age, sex, ethnicity, highest educational/professional qualification, annual gross household income and Townsend deprivation index; Model 3–adjusted for chronological age, sex, ethnicity, highest educational/professional qualification, annual gross household income, Townsend deprivation index and body fat percentage. Estimates shown are ordinary least squares regression beta coefficients and 95% confidence intervals. Asterisks indicate statistically significant associations, after correcting *p*-values for multiple testing using the Benjamini-Hochberg procedure. Sample sizes are reported in Table S7. SD = standard deviation

**Table S12.** Age-stratified associations of loneliness and isolation with the MMPS

| | Model 1 (adj. age and sex) | | | | Model 2 (full adjustment) | | | | Model 3 (incl. body fat %) | | | |
|---|---|---|---|---|---|---|---|---|---|---|---|---|
| | $\beta$ | 95% CI | | $p$ | $\beta$ | 95% CI | | $p$ | $\beta$ | 95% CI | | $p$ |
| < 65 years | | | | | | | | | | | | |
| Loneliness | | | | | | | | | | | | |
| No | Reference | | | | | | | | | | | |
| Yes | 0.25 | 0.23 | 0.26 | <0.001 | 0.16 | 0.14 | 0.17 | <0.001 | 0.13 | 0.11 | 0.14 | <0.001 |
| 0 | Reference | | | | | | | | | | | |
| 1 | 0.11 | 0.10 | 0.12 | <0.001 | 0.06 | 0.05 | 0.07 | <0.001 | 0.05 | 0.04 | 0.05 | <0.001 |
| 2 | 0.28 | 0.26 | 0.29 | <0.001 | 0.17 | 0.16 | 0.19 | <0.001 | 0.14 | 0.12 | 0.16 | <0.001 |
| Isolation | | | | | | | | | | | | |
| No | Reference | | | | | | | | | | | |
| Yes | 0.24 | 0.22 | 0.25 | <0.001 | 0.14 | 0.13 | 0.16 | <0.001 | 0.13 | 0.12 | 0.15 | <0.001 |
| 0 | Reference | | | | | | | | | | | |
| 1 | 0.13 | 0.12 | 0.14 | <0.001 | 0.08 | 0.07 | 0.09 | <0.001 | 0.06 | 0.06 | 0.07 | <0.001 |
| 2 | 0.28 | 0.26 | 0.30 | <0.001 | 0.17 | 0.16 | 0.19 | <0.001 | 0.15 | 0.14 | 0.17 | <0.001 |
| 3 | 0.46 | 0.41 | 0.52 | <0.001 | 0.29 | 0.24 | 0.34 | <0.001 | 0.28 | 0.23 | 0.32 | <0.001 |
| Loneliness and isolation | | | | | | | | | | | | |
| Neither | Reference | | | | | | | | | | | |
| Lonely | 0.22 | 0.20 | 0.24 | <0.001 | 0.14 | 0.12 | 0.16 | <0.001 | 0.11 | 0.09 | 0.13 | <0.001 |
| Isolated | 0.22 | 0.20 | 0.23 | <0.001 | 0.13 | 0.12 | 0.15 | <0.001 | 0.12 | 0.11 | 0.14 | <0.001 |
| Both | 0.42 | 0.39 | 0.46 | <0.001 | 0.27 | 0.23 | 0.30 | <0.001 | 0.24 | 0.20 | 0.27 | <0.001 |
| ≥ 65 years | | | | | | | | | | | | |
| Loneliness | | | | | | | | | | | | |
| No | Reference | | | | | | | | | | | |
| Yes | 0.20 | 0.16 | 0.24 | <0.001 | 0.14 | 0.10 | 0.18 | <0.001 | 0.12 | 0.08 | 0.16 | <0.001 |
| 0 | Reference | | | | | | | | | | | |
| 1 | 0.08 | 0.06 | 0.10 | <0.001 | 0.04 | 0.02 | 0.06 | <0.001 | 0.04 | 0.02 | 0.06 | <0.001 |
| 2 | 0.22 | 0.18 | 0.26 | <0.001 | 0.15 | 0.11 | 0.19 | <0.001 | 0.13 | 0.10 | 0.17 | <0.001 |
| Isolation | | | | | | | | | | | | |
| No | Reference | | | | | | | | | | | |
| Yes | 0.27 | 0.24 | 0.31 | <0.001 | 0.18 | 0.15 | 0.22 | <0.001 | 0.19 | 0.16 | 0.22 | <0.001 |
| 0 | Reference | | | | | | | | | | | |
| 1 | 0.13 | 0.11 | 0.15 | <0.001 | 0.07 | 0.05 | 0.09 | <0.001 | 0.07 | 0.05 | 0.09 | <0.001 |
| 2 | 0.31 | 0.28 | 0.35 | <0.001 | 0.21 | 0.17 | 0.24 | <0.001 | 0.21 | 0.18 | 0.24 | <0.001 |
| 3 | 0.52 | 0.41 | 0.63 | <0.001 | 0.38 | 0.26 | 0.49 | <0.001 | 0.38 | 0.28 | 0.49 | <0.001 |
| Loneliness and isolation | | | | | | | | | | | | |
| Neither | Reference | | | | | | | | | | | |
| Lonely | 0.16 | 0.12 | 0.21 | <0.001 | 0.11 | 0.07 | 0.16 | <0.001 | 0.10 | 0.05 | 0.14 | <0.001 |
| Isolated | 0.26 | 0.22 | 0.29 | <0.001 | 0.17 | 0.14 | 0.21 | <0.001 | 0.18 | 0.15 | 0.21 | <0.001 |
| Both | 0.42 | 0.33 | 0.50 | <0.001 | 0.29 | 0.21 | 0.37 | <0.001 | 0.28 | 0.20 | 0.36 | <0.001 |

*Note:* CI = confidence interval. Model 1–adjusted for chronological age and sex; Model 2–adjusted for chronological age, sex, ethnicity, highest educational/professional qualification, annual gross household income and Townsend deprivation index; Model 3–adjusted for chronological age, sex, ethnicity, highest educational/professional qualification, annual gross household income, Townsend deprivation index and body fat percentage. *P*-values shown are corrected for multiple testing using the Benjamini-Hochberg procedure (across all exposures and models, separately in individuals aged < 65 and ≥ 65 years). Shaded cells indicate $p < 0.05$.

### Cross-product interactions MMPS

**Table S13.** Cross-product interactions MMPS

| | Model 1 (adj. age and sex) | | | | Model 2 (full adjustment) | | | | Model 3 (incl. body fat %) | | | |
|---|---|---|---|---|---|---|---|---|---|---|---|---|
| | $\beta$ | 95% CI | | $p$ | $\beta$ | 95% CI | | $p$ | $\beta$ | 95% CI | | $p$ |
| Sex | | | | | | | | | | | | |
| Loneliness | | | | | | | | | | | | |
| Yes | 0.045 | 0.013 | 0.076 | 0.027 | 0.019 | -0.012 | 0.050 | 0.339 | 0.045 | 0.015 | 0.074 | 0.022 |
| 1 | -0.010 | -0.027 | 0.008 | 0.391 | -0.009 | -0.026 | 0.009 | 0.397 | 0.011 | -0.005 | 0.028 | 0.313 |
| 2 | 0.043 | 0.011 | 0.075 | 0.029 | 0.018 | -0.014 | 0.049 | 0.383 | 0.048 | 0.019 | 0.078 | 0.021 |
| Isolation | | | | | | | | | | | | |
| Yes | -0.018 | -0.044 | 0.009 | 0.313 | -0.029 | -0.055 | -0.003 | 0.065 | -0.008 | -0.033 | 0.017 | 0.596 |
| 1 | -0.028 | -0.044 | -0.012 | 0.021 | -0.023 | -0.039 | -0.008 | 0.022 | -0.005 | -0.020 | 0.010 | 0.613 |
| 2 | -0.038 | -0.066 | -0.009 | 0.030 | -0.041 | -0.069 | -0.013 | 0.022 | -0.017 | -0.044 | 0.009 | 0.313 |
| 3 | -0.076 | -0.175 | 0.023 | 0.268 | -0.115 | -0.213 | -0.018 | 0.054 | -0.016 | -0.108 | 0.077 | 0.740 |
| Loneliness/isolation | | | | | | | | | | | | |
| Lonely | 0.044 | 0.008 | 0.080 | 0.047 | 0.023 | -0.011 | 0.058 | 0.313 | 0.045 | 0.012 | 0.079 | 0.029 |
| Isolated | -0.025 | -0.053 | 0.004 | 0.203 | -0.032 | -0.060 | -0.004 | 0.063 | -0.014 | -0.041 | 0.013 | 0.397 |
| Both | -0.011 | -0.076 | 0.054 | 0.740 | -0.034 | -0.097 | 0.030 | 0.391 | 0.012 | -0.049 | 0.073 | 0.740 |
| Age (categorical) | | | | | | | | | | | | |
| Loneliness | | | | | | | | | | | | |
| Yes | -0.050 | -0.092 | -0.008 | 0.086 | -0.023 | -0.064 | 0.019 | 0.401 | -0.012 | -0.051 | 0.028 | 0.617 |
| 1 | -0.037 | -0.059 | -0.015 | 0.035 | -0.022 | -0.044 | -0.000 | 0.117 | -0.010 | -0.030 | 0.011 | 0.472 |
| 2 | -0.060 | -0.102 | -0.017 | 0.046 | -0.029 | -0.071 | 0.013 | 0.289 | -0.015 | -0.055 | 0.025 | 0.564 |
| Isolation | | | | | | | | | | | | |
| Yes | 0.037 | 0.002 | 0.071 | 0.107 | 0.037 | 0.003 | 0.070 | 0.107 | 0.048 | 0.016 | 0.081 | 0.046 |
| 1 | -0.004 | -0.024 | 0.016 | 0.758 | -0.010 | -0.030 | 0.010 | 0.419 | -0.000 | -0.019 | 0.019 | 0.965 |
| 2 | 0.030 | -0.006 | 0.067 | 0.218 | 0.026 | -0.010 | 0.062 | 0.273 | 0.042 | 0.008 | 0.076 | 0.077 |
| 3 | 0.067 | -0.053 | 0.188 | 0.401 | 0.095 | -0.023 | 0.213 | 0.229 | 0.106 | -0.007 | 0.219 | 0.150 |
| Loneliness/isolation | | | | | | | | | | | | |
| Lonely | -0.063 | -0.110 | -0.015 | 0.061 | -0.037 | -0.084 | 0.010 | 0.231 | -0.025 | -0.069 | 0.020 | 0.401 |
| Isolated | 0.042 | 0.005 | 0.079 | 0.102 | 0.037 | 0.001 | 0.073 | 0.117 | 0.049 | 0.015 | 0.084 | 0.046 |
| Both | -0.009 | -0.095 | 0.077 | 0.873 | 0.025 | -0.059 | 0.110 | 0.617 | 0.036 | -0.044 | 0.117 | 0.472 |
| Age (continuous) | | | | | | | | | | | | |
| Loneliness | | | | | | | | | | | | |
| Yes | -0.003 | -0.005 | -0.001 | 0.005 | -0.002 | -0.004 | 0.000 | 0.105 | -0.001 | -0.002 | 0.001 | 0.671 |
| 1 | -0.002 | -0.003 | -0.001 | 0.009 | -0.001 | -0.002 | 0.000 | 0.184 | 0.000 | -0.001 | 0.001 | 0.995 |
| 2 | -0.004 | -0.006 | -0.002 | 0.002 | -0.002 | -0.004 | -0.000 | 0.074 | -0.001 | -0.002 | 0.001 | 0.671 |
| Isolation | | | | | | | | | | | | |
| Yes | 0.003 | 0.001 | 0.005 | 0.004 | 0.002 | 0.000 | 0.003 | 0.074 | 0.003 | 0.001 | 0.005 | 0.002 |
| 1 | 0.001 | -0.000 | 0.002 | 0.220 | -0.000 | -0.001 | 0.001 | 0.930 | 0.001 | -0.000 | 0.001 | 0.361 |
| 2 | 0.003 | 0.002 | 0.005 | 0.002 | 0.002 | 0.000 | 0.004 | 0.075 | 0.003 | 0.002 | 0.005 | 0.002 |
| 3 | -0.001 | -0.007 | 0.005 | 0.853 | -0.001 | -0.007 | 0.005 | 0.885 | 0.001 | -0.004 | 0.007 | 0.791 |
| Loneliness/isolation | | | | | | | | | | | | |
| Lonely | -0.004 | -0.006 | -0.002 | 0.002 | -0.003 | -0.005 | -0.000 | 0.056 | -0.001 | -0.003 | 0.001 | 0.361 |
| Isolated | 0.003 | 0.001 | 0.005 | 0.004 | 0.002 | 0.000 | 0.004 | 0.074 | 0.003 | 0.001 | 0.005 | 0.002 |
| Both | 0.000 | -0.004 | 0.004 | 0.973 | 0.000 | -0.004 | 0.004 | 0.930 | 0.002 | -0.002 | 0.006 | 0.498 |

*Note:* CI = confidence interval. Model 1–adjusted for chronological age and sex (if applicable); Model 2–adjusted for chronological age, sex (if applicable), ethnicity, highest educational/professional qualification, annual gross household income and Townsend deprivation index; Model 3–adjusted for chronological age, sex (if applicable), ethnicity, highest educational/professional qualification, annual gross household income, Townsend deprivation index and body fat percentage. *P*-values shown are corrected for multiple testing using the Benjamini-Hochberg procedure (across all exposures and models, separately for sex, age [categorical] and age [continuous]). Shaded cells indicate $p < 0.05$.

### Sample sizes incident cardiometabolic outcomes

**Table S14.** Sample sizes incident cardiometabolic outcomes

| | | | Follow-up | | Incidence / 1000 person-years | | | |
|---|---|---|---|---|---|---|---|---|
| Cardiometabolic outcomes | $N_{\text{incident}}$ | Person-years | Median | IQR | Incidence | 95% CI | | $N_{\text{no prev.}}$ |
| Any cardiometabolic | 92688 | 3598353 | 13.70 | 1.34 | 25.76 | 25.59 | 25.92 | 92688 |
| Angina (I20) | 17273 | 6044214 | 13.66 | 1.38 | 2.86 | 2.82 | 2.90 | 7612 |
| Cerebral athero. (I65-I67) | 12741 | 6321377 | 13.65 | 1.38 | 2.02 | 1.98 | 2.05 | 4883 |
| CKD (N18) | 23478 | 6203597 | 13.66 | 1.38 | 3.78 | 3.74 | 3.83 | 7939 |
| Coronary athero. (I25) | 37410 | 5998662 | 13.66 | 1.37 | 6.24 | 6.17 | 6.30 | 15338 |
| Heart failure (I50) | 17116 | 6301529 | 13.66 | 1.37 | 2.72 | 2.68 | 2.76 | 5875 |
| Hypertension (I10) | 64987 | 4334688 | 13.67 | 1.36 | 14.99 | 14.88 | 15.11 | 50467 |
| IHD, broad (I20-I25) | 37664 | 5869634 | 13.67 | 1.36 | 6.42 | 6.35 | 6.48 | 18240 |
| Lipoprot. disorders (E78) | 50185 | 5150231 | 13.67 | 1.36 | 9.74 | 9.66 | 9.83 | 29455 |
| Liver cirrhosis (K74) | 2223 | 6371523 | 13.65 | 1.39 | 0.35 | 0.33 | 0.36 | 879 |
| MI, strict (I21) | 12730 | 6193472 | 13.66 | 1.37 | 2.06 | 2.02 | 2.09 | 6146 |
| Obesity (E66) | 37346 | 6010016 | 13.66 | 1.40 | 6.21 | 6.15 | 6.28 | 17923 |
| Renal failure (N17-N19) | 39079 | 6142721 | 13.67 | 1.37 | 6.36 | 6.30 | 6.42 | 15042 |
| Type 2 diabetes (E11) | 31091 | 6044767 | 13.66 | 1.37 | 5.14 | 5.09 | 5.20 | 10740 |

*Note:* athero. = atherosclerosis; CI = confidence interval; CKD = chronic kidney disease; IHD = ischaemic heart disease; IQR = interquartile range; lipoprot. = lipoprotein; MI = myocardial infarction; *N* no prev. = incident cases among participants with none of the cardiometabolic outcomes at baseline. Counts are for the loneliness and isolation analytical sample.

### MileAge delta and cardiometabolic outcomes

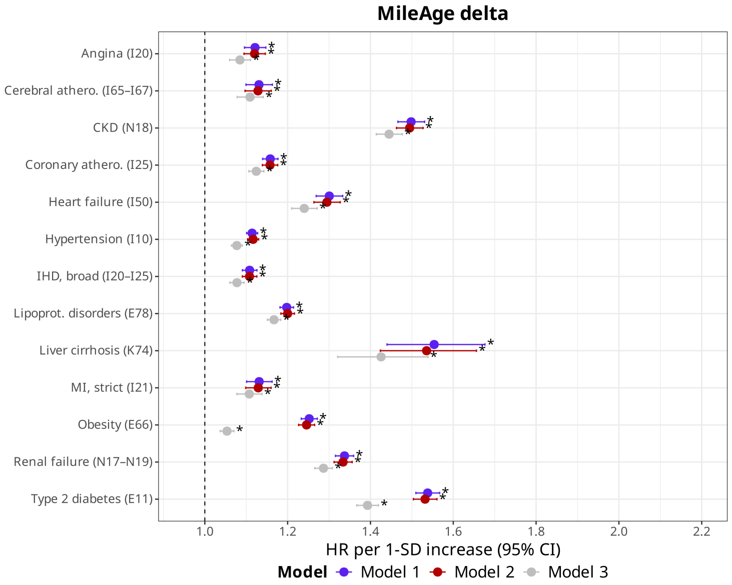


**Figure S9.** MileAge delta and cardiometabolic outcomes across adjustment models. Estimates shown are hazard ratios (HR) and 95% confidence intervals from Cox proportional hazards models for incident cardiometabolic outcomes associated with MileAge delta. athero. = atherosclerosis; CI = confidence interval; CKD = chronic kidney disease; HR = hazard ratio; IHD = ischaemic heart disease; lipoprot. = lipoprotein; MI = myocardial infarction; SD = standard deviation. Model 1–adjusted for chronological age and sex; Model 2–adjusted for chronological age, sex, ethnicity, highest educational/professional qualification, annual gross household income and Townsend deprivation index; Model 3–adjusted for chronological age, sex, ethnicity, highest educational/professional qualification, annual gross household income, Townsend deprivation index and body fat percentage. Time since the baseline assessment (in days) was used as the underlying time axis. Asterisks indicate statistically significant associations, after correcting $p$-values for multiple testing using the Benjamini-Hochberg procedure. Sample sizes are reported in Table S15.

**Table S15.** MileAge delta and cardiometabolic outcomes

| | | | Model 1 (adj. age and sex) | | | | Model 2 (full adjustment) | | | | Model 3 (incl. body fat %) | | | |
|---|---|---|---|---|---|---|---|---|---|---|---|---|---|---|
| Cardiometabolic outcomes | $N_{total}$ | $N_{incident}$ | HR | 95% CI | | $p$ | HR | 95% CI | | $p$ | HR | 95% CI | | $p$ |
| Angina (I20) | 208829 | 7925 | 1.12 | 1.10 | 1.15 | <0.001 | 1.12 | 1.09 | 1.15 | <0.001 | 1.08 | 1.06 | 1.11 | <0.001 |
| Cerebral athero. (I65-I67) | 216533 | 5496 | 1.13 | 1.10 | 1.16 | <0.001 | 1.13 | 1.10 | 1.16 | <0.001 | 1.11 | 1.08 | 1.14 | <0.001 |
| CKD (N18) | 214869 | 10153 | 1.50 | 1.47 | 1.53 | <0.001 | 1.49 | 1.46 | 1.53 | <0.001 | 1.45 | 1.41 | 1.48 | <0.001 |
| Coronary athero. (I25) | 210723 | 16640 | 1.16 | 1.14 | 1.18 | <0.001 | 1.16 | 1.14 | 1.18 | <0.001 | 1.12 | 1.11 | 1.14 | <0.001 |
| Heart failure (I50) | 216307 | 7366 | 1.30 | 1.27 | 1.33 | <0.001 | 1.29 | 1.26 | 1.33 | <0.001 | 1.24 | 1.21 | 1.27 | <0.001 |
| Hypertension (I10) | 160829 | 29592 | 1.11 | 1.10 | 1.13 | <0.001 | 1.12 | 1.10 | 1.13 | <0.001 | 1.08 | 1.06 | 1.09 | <0.001 |
| IHD, broad (I20-I25) | 206033 | 16856 | 1.11 | 1.09 | 1.13 | <0.001 | 1.11 | 1.09 | 1.13 | <0.001 | 1.08 | 1.06 | 1.09 | <0.001 |
| Lipoprot. disorders (E78) | 185358 | 22900 | 1.20 | 1.18 | 1.21 | <0.001 | 1.20 | 1.18 | 1.22 | <0.001 | 1.17 | 1.15 | 1.18 | <0.001 |
| Liver cirrhosis (K74) | 216979 | 758 | 1.55 | 1.44 | 1.68 | <0.001 | 1.54 | 1.42 | 1.66 | <0.001 | 1.43 | 1.32 | 1.54 | <0.001 |
| MI, strict (I21) | 212468 | 5635 | 1.13 | 1.10 | 1.16 | <0.001 | 1.13 | 1.10 | 1.16 | <0.001 | 1.11 | 1.08 | 1.14 | <0.001 |
| Obesity (E66) | 211838 | 17031 | 1.25 | 1.23 | 1.27 | <0.001 | 1.25 | 1.23 | 1.27 | <0.001 | 1.05 | 1.04 | 1.07 | <0.001 |
| Renal failure (N17-N19) | 214371 | 16866 | 1.34 | 1.32 | 1.36 | <0.001 | 1.33 | 1.31 | 1.36 | <0.001 | 1.29 | 1.27 | 1.31 | <0.001 |
| Type 2 diabetes (E11) | 213135 | 12872 | 1.54 | 1.51 | 1.57 | <0.001 | 1.53 | 1.50 | 1.56 | <0.001 | 1.39 | 1.37 | 1.42 | <0.001 |

*Note:* athero. = atherosclerosis; CI = confidence interval; CKD = chronic kidney disease; HR = hazard ratio; IHD = ischaemic heart disease; lipoprot. = lipoprotein; MI = myocardial infarction. Time since the baseline assessment (in days) was used as the underlying time axis. Model 1–adjusted for chronological age and sex; Model 2–adjusted for chronological age, sex, ethnicity, highest educational/professional qualification, annual gross household income and Townsend deprivation index; Model 3–adjusted for chronological age, sex, ethnicity, highest educational/professional qualification, annual gross household income, Townsend deprivation index and body fat percentage. *P*-values shown are corrected for multiple testing using the Benjamini-Hochberg procedure (across cardiometabolic outcomes and models). Shaded cells indicate $p < 0.05$.

### MMPS and cardiometabolic outcomes

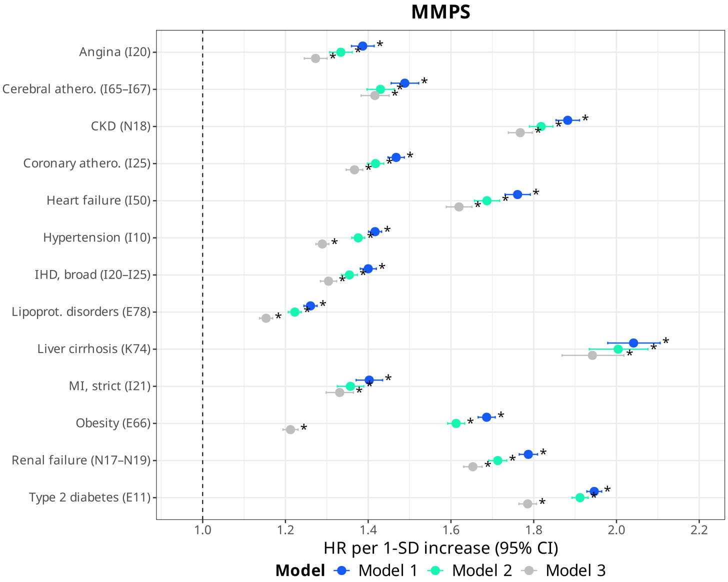


**Figure S10.** MMPS and cardiometabolic outcomes across adjustment models. Estimates shown are hazard ratios (HR) and 95% confidence intervals from Cox proportional hazards models for incident cardiometabolic outcomes associated with the MMPS. athero. = atherosclerosis; CI = confidence interval; CKD = chronic kidney disease; HR = hazard ratio; IHD = ischaemic heart disease; lipoprot. = lipoprotein; MI = myocardial infarction; SD = standard deviation. Model 1–adjusted for chronological age and sex; Model 2–adjusted for chronological age, sex, ethnicity, highest educational/professional qualification, annual gross household income and Townsend deprivation index; Model 3–adjusted for chronological age, sex, ethnicity, highest educational/professional qualification, annual gross household income, Townsend deprivation index and body fat percentage. Time since the baseline assessment (in days) was used as the underlying time axis. Asterisks indicate statistically significant associations, after correcting $p$-values for multiple testing using the Benjamini-Hochberg procedure. Sample sizes are reported in Table S16.

**Table S16.** MMPS and cardiometabolic outcomes

| | | | Model 1 (adj. age and sex) | | | | Model 2 (full adjustment) | | | | Model 3 (incl. body fat %) | | | |
|---|---|---|---|---|---|---|---|---|---|---|---|---|---|---|
| Cardiometabolic outcomes | $N_{total}$ | $N_{incident}$ | HR | 95% CI | | $p$ | HR | 95% CI | | $p$ | HR | 95% CI | | $p$ |
| Angina (I20) | 228691 | 8913 | 1.39 | 1.36 | 1.41 | <0.001 | 1.33 | 1.31 | 1.36 | <0.001 | 1.27 | 1.25 | 1.30 | <0.001 |
| Cerebral athero. (I65-I67) | 237406 | 6339 | 1.49 | 1.46 | 1.52 | <0.001 | 1.43 | 1.40 | 1.46 | <0.001 | 1.42 | 1.38 | 1.45 | <0.001 |
| CKD (N18) | 235336 | 11932 | 1.88 | 1.85 | 1.91 | <0.001 | 1.82 | 1.79 | 1.85 | <0.001 | 1.77 | 1.74 | 1.80 | <0.001 |
| Coronary athero. (I25) | 230790 | 18835 | 1.47 | 1.45 | 1.49 | <0.001 | 1.42 | 1.40 | 1.44 | <0.001 | 1.37 | 1.35 | 1.39 | <0.001 |
| Heart failure (I50) | 237081 | 8666 | 1.76 | 1.73 | 1.79 | <0.001 | 1.69 | 1.66 | 1.72 | <0.001 | 1.62 | 1.59 | 1.65 | <0.001 |
| Hypertension (I10) | 174645 | 32698 | 1.42 | 1.40 | 1.43 | <0.001 | 1.38 | 1.36 | 1.39 | <0.001 | 1.29 | 1.27 | 1.30 | <0.001 |
| IHD, broad (I20-I25) | 225562 | 18995 | 1.40 | 1.38 | 1.42 | <0.001 | 1.35 | 1.34 | 1.37 | <0.001 | 1.30 | 1.28 | 1.32 | <0.001 |
| Lipoprot. disorders (E78) | 202109 | 25647 | 1.26 | 1.24 | 1.28 | <0.001 | 1.22 | 1.21 | 1.24 | <0.001 | 1.15 | 1.14 | 1.17 | <0.001 |
| Liver cirrhosis (K74) | 237891 | 987 | 2.04 | 1.98 | 2.11 | <0.001 | 2.00 | 1.93 | 2.08 | <0.001 | 1.94 | 1.87 | 2.02 | <0.001 |
| MI, strict (I21) | 232802 | 6401 | 1.40 | 1.37 | 1.43 | <0.001 | 1.36 | 1.33 | 1.39 | <0.001 | 1.33 | 1.30 | 1.36 | <0.001 |
| Obesity (E66) | 232065 | 19019 | 1.69 | 1.67 | 1.71 | <0.001 | 1.61 | 1.59 | 1.63 | <0.001 | 1.21 | 1.19 | 1.23 | <0.001 |
| Renal failure (N17-N19) | 234690 | 19627 | 1.79 | 1.77 | 1.81 | <0.001 | 1.71 | 1.69 | 1.73 | <0.001 | 1.65 | 1.63 | 1.68 | <0.001 |
| Type 2 diabetes (E11) | 231986 | 15638 | 1.95 | 1.93 | 1.96 | <0.001 | 1.91 | 1.89 | 1.93 | <0.001 | 1.79 | 1.76 | 1.81 | <0.001 |

*Note:* athero. = atherosclerosis; CI = confidence interval; CKD = chronic kidney disease; HR = hazard ratio; IHD = ischaemic heart disease; lipoprot. = lipoprotein; MI = myocardial infarction. Time since the baseline assessment (in days) was used as the underlying time axis. Model 1–adjusted for chronological age and sex; Model 2–adjusted for chronological age, sex, ethnicity, highest educational/professional qualification, annual gross household income and Townsend deprivation index; Model 3–adjusted for chronological age, sex, ethnicity, highest educational/professional qualification, annual gross household income, Townsend deprivation index and body fat percentage. *P*-values shown are corrected for multiple testing using the Benjamini-Hochberg procedure (across cardiometabolic outcomes and models). Shaded cells indicate $p < 0.05$.

### Loneliness and cardiometabolic outcomes

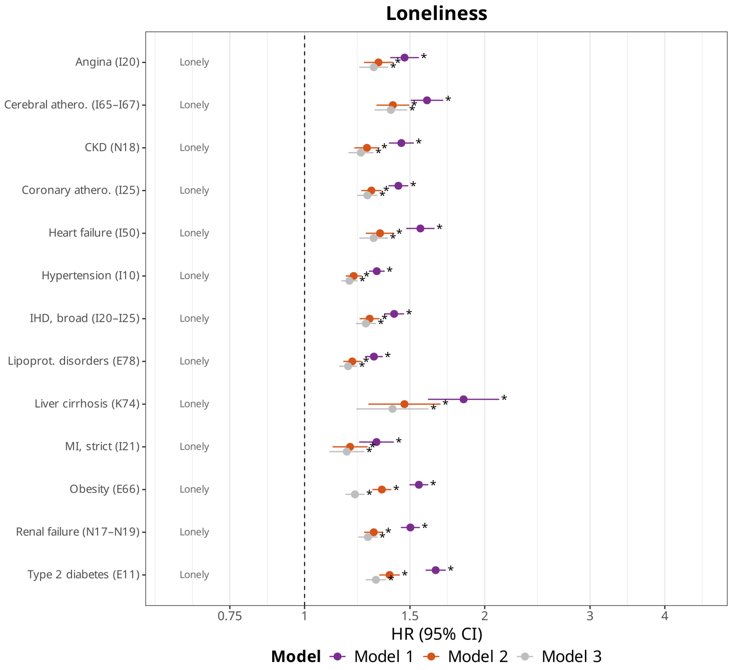


**Figure S11.** Loneliness (binary) and cardiometabolic outcomes across adjustment models. Estimates shown are hazard ratios (HR) and 95% confidence intervals from Cox proportional hazards models for incident cardiometabolic outcomes by loneliness (yes/no). athero. = atherosclerosis; CI = confidence interval; CKD = chronic kidney disease; HR = hazard ratio; IHD = ischaemic heart disease; lipoprot. = lipoprotein; MI = myocardial infarction. Model 1–adjusted for chronological age and sex; Model 2–adjusted for chronological age, sex, ethnicity, highest educational/professional qualification, annual gross household income and Townsend deprivation index; Model 3–adjusted for chronological age, sex, ethnicity, highest educational/professional qualification, annual gross household income, Townsend deprivation index and body fat percentage. Hazard ratios are shown on a log scale. Time since the baseline assessment (in days) was used as the underlying time axis. Asterisks indicate statistically significant associations, after correcting $p$-values for multiple testing using the Benjamini-Hochberg procedure. Sample sizes are reported in Table S17.

**Table S17.** Loneliness and cardiometabolic outcomes

| | | | | Model 1 (adj. age and sex) | | | | Model 2 (full adjustment) | | | | Model 3 (incl. body fat %) | | | |
|---|---|---|---|---|---|---|---|---|---|---|---|---|---|---|---|
| Cardiometabolic outcomes | Loneliness | $N_{total}$ | $N_{incident}$ | HR | 95% CI | | $p$ | HR | 95% CI | | $p$ | HR | 95% CI | | $p$ |
| Angina (I20) | Not lonely | 434942 | 15905 | | | | | | Reference | | | | | | |
| | Lonely | 27385 | 1368 | 1.47 | 1.39 | 1.55 | <0.001 | 1.33 | 1.26 | 1.40 | <0.001 | 1.31 | 1.23 | 1.38 | <0.001 |
| Cerebral athero. (I65-I67) | Not lonely | 450407 | 11667 | | | | | | Reference | | | | | | |
| | Lonely | 29014 | 1074 | 1.60 | 1.50 | 1.71 | <0.001 | 1.40 | 1.32 | 1.50 | <0.001 | 1.39 | 1.31 | 1.48 | <0.001 |
| CKD (N18) | Not lonely | 446631 | 21657 | | | | | | Reference | | | | | | |
| | Lonely | 28748 | 1821 | 1.45 | 1.38 | 1.52 | <0.001 | 1.27 | 1.21 | 1.33 | <0.001 | 1.24 | 1.18 | 1.30 | <0.001 |
| Coronary athero. (I25) | Not lonely | 438450 | 34545 | | | | | | Reference | | | | | | |
| | Lonely | 27814 | 2865 | 1.43 | 1.38 | 1.49 | <0.001 | 1.29 | 1.24 | 1.34 | <0.001 | 1.27 | 1.23 | 1.32 | <0.001 |
| Heart failure (I50) | Not lonely | 449868 | 15713 | | | | | | Reference | | | | | | |
| | Lonely | 28947 | 1403 | 1.56 | 1.48 | 1.65 | <0.001 | 1.34 | 1.27 | 1.41 | <0.001 | 1.30 | 1.23 | 1.38 | <0.001 |
| Hypertension (I10) | Not lonely | 332959 | 60540 | | | | | | Reference | | | | | | |
| | Lonely | 20146 | 4447 | 1.32 | 1.28 | 1.36 | <0.001 | 1.21 | 1.17 | 1.25 | <0.001 | 1.19 | 1.15 | 1.23 | <0.001 |
| IHD, broad (I20-I25) | Not lonely | 429157 | 34832 | | | | | | Reference | | | | | | |
| | Lonely | 26854 | 2832 | 1.41 | 1.36 | 1.47 | <0.001 | 1.28 | 1.24 | 1.33 | <0.001 | 1.27 | 1.22 | 1.32 | <0.001 |
| Lipoprot. disorders (E78) | Not lonely | 385519 | 46649 | | | | | | Reference | | | | | | |
| | Lonely | 24093 | 3536 | 1.31 | 1.26 | 1.35 | <0.001 | 1.20 | 1.16 | 1.24 | <0.001 | 1.18 | 1.14 | 1.22 | <0.001 |
| Liver cirrhosis (K74) | Not lonely | 451308 | 1995 | | | | | | Reference | | | | | | |
| | Lonely | 29073 | 228 | 1.84 | 1.61 | 2.12 | <0.001 | 1.47 | 1.28 | 1.69 | <0.001 | 1.40 | 1.22 | 1.61 | <0.001 |
| MI, strict (I21) | Not lonely | 442213 | 11801 | | | | | | Reference | | | | | | |
| | Lonely | 28151 | 929 | 1.32 | 1.23 | 1.41 | <0.001 | 1.19 | 1.11 | 1.27 | <0.001 | 1.18 | 1.10 | 1.26 | <0.001 |
| Obesity (E66) | Not lonely | 440276 | 34113 | | | | | | Reference | | | | | | |
| | Lonely | 28036 | 3233 | 1.55 | 1.50 | 1.61 | <0.001 | 1.35 | 1.30 | 1.40 | <0.001 | 1.21 | 1.17 | 1.26 | <0.001 |
| Renal failure (N17-N19) | Not lonely | 445413 | 35958 | | | | | | Reference | | | | | | |
| | Lonely | 28620 | 3121 | 1.50 | 1.45 | 1.56 | <0.001 | 1.30 | 1.26 | 1.35 | <0.001 | 1.28 | 1.23 | 1.32 | <0.001 |
| Type 2 diabetes (E11) | Not lonely | 440670 | 28311 | | | | | | Reference | | | | | | |
| | Lonely | 27928 | 2780 | 1.66 | 1.59 | 1.72 | <0.001 | 1.39 | 1.33 | 1.44 | <0.001 | 1.32 | 1.27 | 1.37 | <0.001 |

*Note:* athero. = atherosclerosis; CI = confidence interval; CKD = chronic kidney disease; HR = hazard ratio; IHD = ischaemic heart disease; lipoprot. = lipoprotein; MI = myocardial infarction. Time since the baseline assessment (in days) was used as the underlying time axis. Model 1–adjusted for chronological age and sex; Model 2–adjusted for chronological age, sex, ethnicity, highest educational/professional qualification, annual gross household income and Townsend deprivation index; Model 3–adjusted for chronological age, sex, ethnicity, highest educational/professional qualification, annual gross household income, Townsend deprivation index and body fat percentage. *P*-values shown are corrected for multiple testing using the Benjamini-Hochberg procedure (across cardiometabolic outcomes and models). Shaded cells indicate $p < 0.05$.

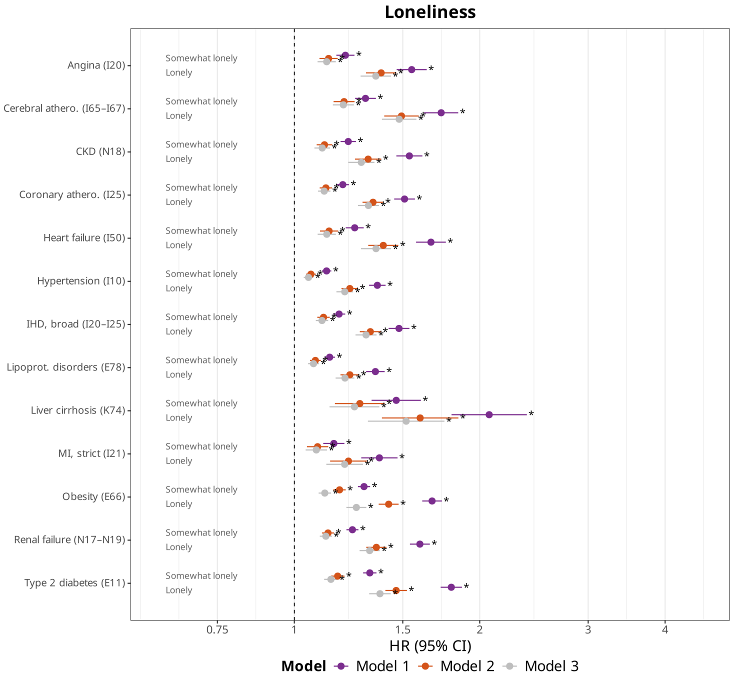


**Figure S12.** Loneliness (ordinal) and cardiometabolic outcomes across adjustment models. Estimates shown are hazard ratios (HR) and 95% confidence intervals from Cox proportional hazards models for incident cardiometabolic outcomes by loneliness (ordinal: not lonely, somewhat lonely, lonely). athero. = atherosclerosis; CI = confidence interval; CKD = chronic kidney disease; HR = hazard ratio; IHD = ischaemic heart disease; lipoprot. = lipoprotein; MI = myocardial infarction. Model 1–adjusted for chronological age and sex; Model 2–adjusted for chronological age, sex, ethnicity, highest educational/professional qualification, annual gross household income and Townsend deprivation index; Model 3–adjusted for chronological age, sex, ethnicity, highest educational/professional qualification, annual gross household income, Townsend deprivation index and body fat percentage. Hazard ratios are shown on a log scale. Time since the baseline assessment (in days) was used as the underlying time axis. Asterisks indicate statistically significant associations, after correcting *p*-values for multiple testing using the Benjamini-Hochberg procedure. Sample sizes are reported in Table S18.

**Table S18.** Loneliness and cardiometabolic outcomes

| | | | | Model 1 (adj. age and sex) | | | | Model 2 (full adjustment) | | | | Model 3 (incl. body fat %) | | | |
|---|---|---|---|---|---|---|---|---|---|---|---|---|---|---|---|
| Cardiometabolic outcomes | Loneliness | $N_{total}$ | $N_{incident}$ | HR | 95% CI | | $p$ | HR | 95% CI | | $p$ | HR | 95% CI | | $p$ |
| Angina (I20) | Not lonely | 319732 | 11094 | Reference | | | | | | | | | | | |
| | Somewhat lonely | 115210 | 4811 | 1.21 | 1.17 | 1.25 | <0.001 | 1.14 | 1.10 | 1.18 | <0.001 | 1.13 | 1.09 | 1.17 | <0.001 |
| | Lonely | 27385 | 1368 | 1.55 | 1.47 | 1.64 | <0.001 | 1.38 | 1.31 | 1.46 | <0.001 | 1.36 | 1.28 | 1.44 | <0.001 |
| Cerebral athero. (I65–I67) | Not lonely | 330092 | 7926 | Reference | | | | | | | | | | | |
| | Somewhat lonely | 120315 | 3741 | 1.30 | 1.26 | 1.36 | <0.001 | 1.20 | 1.16 | 1.25 | <0.001 | 1.20 | 1.16 | 1.25 | <0.001 |
| | Lonely | 29014 | 1074 | 1.73 | 1.62 | 1.85 | <0.001 | 1.49 | 1.40 | 1.59 | <0.001 | 1.48 | 1.39 | 1.58 | <0.001 |
| CKD (N18) | Not lonely | 327392 | 15007 | Reference | | | | | | | | | | | |
| | Somewhat lonely | 119239 | 6650 | 1.22 | 1.19 | 1.26 | <0.001 | 1.12 | 1.09 | 1.15 | <0.001 | 1.11 | 1.08 | 1.14 | <0.001 |
| | Lonely | 28748 | 1821 | 1.54 | 1.46 | 1.61 | <0.001 | 1.32 | 1.25 | 1.38 | <0.001 | 1.28 | 1.22 | 1.35 | <0.001 |
| Coronary athero. (I25) | Not lonely | 321934 | 24156 | Reference | | | | | | | | | | | |
| | Somewhat lonely | 116516 | 10389 | 1.20 | 1.17 | 1.23 | <0.001 | 1.13 | 1.10 | 1.15 | <0.001 | 1.12 | 1.09 | 1.14 | <0.001 |
| | Lonely | 27814 | 2865 | 1.51 | 1.45 | 1.57 | <0.001 | 1.34 | 1.29 | 1.40 | <0.001 | 1.32 | 1.27 | 1.37 | <0.001 |
| Heart failure (I50) | Not lonely | 329747 | 10807 | Reference | | | | | | | | | | | |
| | Somewhat lonely | 120121 | 4906 | 1.25 | 1.21 | 1.30 | <0.001 | 1.14 | 1.10 | 1.18 | <0.001 | 1.13 | 1.09 | 1.17 | <0.001 |
| | Lonely | 28947 | 1403 | 1.67 | 1.58 | 1.76 | <0.001 | 1.39 | 1.32 | 1.48 | <0.001 | 1.36 | 1.28 | 1.44 | <0.001 |
| Hypertension (I10) | Not lonely | 246255 | 43458 | Reference | | | | | | | | | | | |
| | Somewhat lonely | 86704 | 17082 | 1.13 | 1.11 | 1.15 | <0.001 | 1.06 | 1.05 | 1.08 | <0.001 | 1.05 | 1.04 | 1.07 | <0.001 |
| | Lonely | 20146 | 4447 | 1.36 | 1.32 | 1.41 | <0.001 | 1.23 | 1.19 | 1.27 | <0.001 | 1.21 | 1.17 | 1.25 | <0.001 |
| IHD, broad (I20-I25) | Not lonely | 315726 | 24512 | Reference | | | | | | | | | | | |
| | Somewhat lonely | 113431 | 10320 | 1.18 | 1.16 | 1.21 | <0.001 | 1.12 | 1.09 | 1.14 | <0.001 | 1.11 | 1.08 | 1.14 | <0.001 |
| | Lonely | 26854 | 2832 | 1.48 | 1.42 | 1.54 | <0.001 | 1.33 | 1.28 | 1.38 | <0.001 | 1.31 | 1.26 | 1.36 | <0.001 |
| Lipoprot. disorders (E78) | Not lonely | 283947 | 33206 | Reference | | | | | | | | | | | |
| | Somewhat lonely | 101572 | 13443 | 1.14 | 1.12 | 1.16 | <0.001 | 1.08 | 1.06 | 1.10 | <0.001 | 1.07 | 1.05 | 1.10 | <0.001 |
| | Lonely | 24093 | 3536 | 1.35 | 1.31 | 1.40 | <0.001 | 1.23 | 1.19 | 1.27 | <0.001 | 1.21 | 1.17 | 1.25 | <0.001 |
| Liver cirrhosis (K74) | Not lonely | 330726 | 1302 | Reference | | | | | | | | | | | |
| | Somewhat lonely | 120582 | 693 | 1.46 | 1.33 | 1.61 | <0.001 | 1.28 | 1.16 | 1.40 | <0.001 | 1.25 | 1.14 | 1.37 | <0.001 |
| | Lonely | 29073 | 228 | 2.07 | 1.80 | 2.39 | <0.001 | 1.60 | 1.39 | 1.85 | <0.001 | 1.52 | 1.32 | 1.75 | <0.001 |
| MI, strict (I21) | Not lonely | 324553 | 8316 | Reference | | | | | | | | | | | |
| | Somewhat lonely | 117660 | 3485 | 1.16 | 1.11 | 1.21 | <0.001 | 1.09 | 1.05 | 1.14 | <0.001 | 1.09 | 1.04 | 1.13 | <0.001 |
| | Lonely | 28151 | 929 | 1.37 | 1.28 | 1.47 | <0.001 | 1.22 | 1.14 | 1.31 | <0.001 | 1.21 | 1.13 | 1.29 | <0.001 |
| Obesity (E66) | Not lonely | 323180 | 23326 | Reference | | | | | | | | | | | |
| | Somewhat lonely | 117096 | 10787 | 1.30 | 1.27 | 1.33 | <0.001 | 1.18 | 1.16 | 1.21 | <0.001 | 1.12 | 1.10 | 1.15 | <0.001 |
| | Lonely | 28036 | 3233 | 1.67 | 1.61 | 1.74 | <0.001 | 1.42 | 1.37 | 1.48 | <0.001 | 1.26 | 1.21 | 1.31 | <0.001 |
| Renal failure (N17-N19) | Not lonely | 326541 | 24838 | Reference | | | | | | | | | | | |
| | Somewhat lonely | 118872 | 11120 | 1.24 | 1.22 | 1.27 | <0.001 | 1.13 | 1.11 | 1.16 | <0.001 | 1.12 | 1.10 | 1.15 | <0.001 |
| | Lonely | 28620 | 3121 | 1.60 | 1.54 | 1.66 | <0.001 | 1.36 | 1.31 | 1.41 | <0.001 | 1.33 | 1.28 | 1.38 | <0.001 |
| Type 2 diabetes (E11) | Not lonely | 323592 | 19192 | Reference | | | | | | | | | | | |
| | Somewhat lonely | 117078 | 9119 | 1.33 | 1.29 | 1.36 | <0.001 | 1.18 | 1.15 | 1.21 | <0.001 | 1.15 | 1.12 | 1.18 | <0.001 |
| | Lonely | 27928 | 2780 | 1.80 | 1.73 | 1.87 | <0.001 | 1.46 | 1.41 | 1.52 | <0.001 | 1.38 | 1.32 | 1.43 | <0.001 |

*Note:* athero. = atherosclerosis; CI = confidence interval; CKD = chronic kidney disease; HR = hazard ratio; IHD = ischaemic heart disease; lipoprot. = lipoprotein; MI = myocardial infarction. Time since the baseline assessment (in days) was used as the underlying time axis. Model 1–adjusted for chronological age and sex; Model 2–adjusted for chronological age, sex, ethnicity, highest educational/professional qualification, annual gross household income and Townsend deprivation index; Model 3–adjusted for chronological age, sex, ethnicity, highest educational/professional qualification, annual gross household income, Townsend deprivation index and body fat percentage. *P*-values shown are corrected for multiple testing using the Benjamini-Hochberg procedure (across cardiometabolic outcomes and models). Shaded cells indicate $p < 0.05$.

### Social isolation and cardiometabolic outcomes

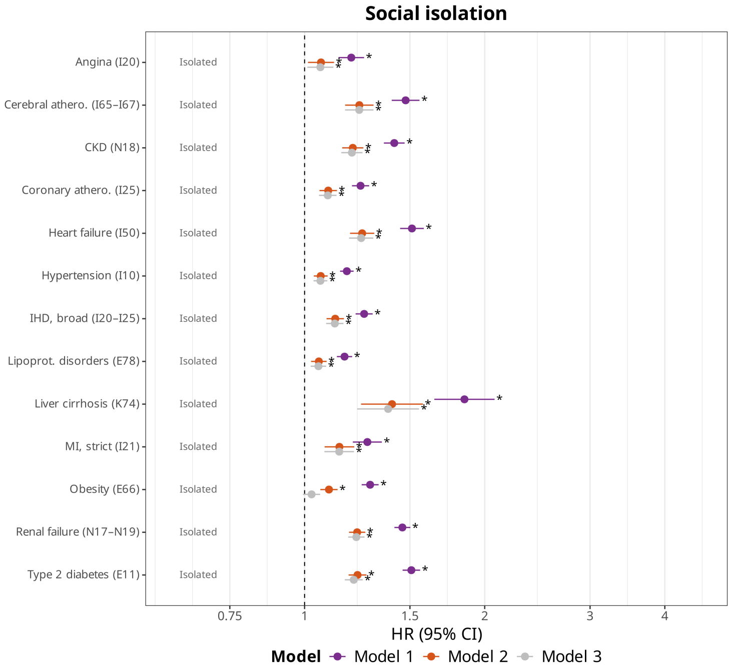


**Figure S13.** Social isolation (binary) and cardiometabolic outcomes across adjustment models. Estimates shown are hazard ratios (HR) and 95% confidence intervals from Cox proportional hazards models for incident cardiometabolic outcomes by social isolation (yes/no). athero. = atherosclerosis; CI = confidence interval; CKD = chronic kidney disease; HR = hazard ratio; IHD = ischaemic heart disease; lipoprot. = lipoprotein; MI = myocardial infarction. Model 1–adjusted for chronological age and sex; Model 2–adjusted for chronological age, sex, ethnicity, highest educational/professional qualification, annual gross household income and Townsend deprivation index; Model 3–adjusted for chronological age, sex, ethnicity, highest educational/professional qualification, annual gross household income, Townsend deprivation index and body fat percentage. Hazard ratios are shown on a log scale. Time since the baseline assessment (in days) was used as the underlying time axis. Asterisks indicate statistically significant associations, after correcting $p$-values for multiple testing using the Benjamini-Hochberg procedure. Sample sizes are reported in Table S19.

**Table S19.** Social isolation and cardiometabolic outcomes

| | | | | Model 1 (adj. age and sex) | | | | Model 2 (full adjustment) | | | | Model 3 (incl. body fat %) | | | |
|---|---|---|---|---|---|---|---|---|---|---|---|---|---|---|---|
| Cardiometabolic outcomes | Social isolation | $N_{total}$ | $N_{incident}$ | HR | 95% CI | | $p$ | HR | 95% CI | | $p$ | HR | 95% CI | | $p$ |
| Angina (I20) | Not isolated | 421121 | 15506 | | | | | | Reference | | | | | | |
| | Isolated | 41206 | 1767 | 1.20 | 1.14 | 1.26 | <0.001 | 1.07 | 1.01 | 1.12 | 0.014 | 1.06 | 1.01 | 1.12 | 0.018 |
| Cerebral athero. (I65-I67) | Not isolated | 436192 | 11209 | | | | | | Reference | | | | | | |
| | Isolated | 43229 | 1532 | 1.48 | 1.40 | 1.56 | <0.001 | 1.23 | 1.17 | 1.30 | <0.001 | 1.23 | 1.17 | 1.30 | <0.001 |
| CKD (N18) | Not isolated | 432587 | 20750 | | | | | | Reference | | | | | | |
| | Isolated | 42792 | 2728 | 1.41 | 1.36 | 1.47 | <0.001 | 1.20 | 1.16 | 1.25 | <0.001 | 1.20 | 1.15 | 1.25 | <0.001 |
| Coronary athero. (I25) | Not isolated | 424552 | 33465 | | | | | | Reference | | | | | | |
| | Isolated | 41712 | 3945 | 1.24 | 1.20 | 1.28 | <0.001 | 1.10 | 1.06 | 1.13 | <0.001 | 1.09 | 1.06 | 1.13 | <0.001 |
| Heart failure (I50) | Not isolated | 435704 | 15010 | | | | | | Reference | | | | | | |
| | Isolated | 43111 | 2106 | 1.51 | 1.44 | 1.58 | <0.001 | 1.25 | 1.19 | 1.31 | <0.001 | 1.24 | 1.19 | 1.30 | <0.001 |
| Hypertension (I10) | Not isolated | 322886 | 58755 | | | | | | Reference | | | | | | |
| | Isolated | 30219 | 6232 | 1.18 | 1.15 | 1.21 | <0.001 | 1.06 | 1.04 | 1.09 | <0.001 | 1.06 | 1.03 | 1.09 | <0.001 |
| IHD, broad (I20-I25) | Not isolated | 415472 | 33662 | | | | | | Reference | | | | | | |
| | Isolated | 40539 | 4002 | 1.26 | 1.22 | 1.30 | <0.001 | 1.13 | 1.09 | 1.16 | <0.001 | 1.12 | 1.09 | 1.16 | <0.001 |
| Lipoprot. disorders (E78) | Not isolated | 373647 | 45247 | | | | | | Reference | | | | | | |
| | Isolated | 35965 | 4938 | 1.17 | 1.13 | 1.20 | <0.001 | 1.06 | 1.03 | 1.09 | <0.001 | 1.05 | 1.02 | 1.09 | <0.001 |
| Liver cirrhosis (K74) | Not isolated | 437056 | 1886 | | | | | | Reference | | | | | | |
| | Isolated | 43325 | 337 | 1.85 | 1.65 | 2.08 | <0.001 | 1.40 | 1.24 | 1.58 | <0.001 | 1.38 | 1.22 | 1.55 | <0.001 |
| MI, strict (I21) | Not isolated | 428200 | 11345 | | | | | | Reference | | | | | | |
| | Isolated | 42164 | 1385 | 1.27 | 1.20 | 1.35 | <0.001 | 1.14 | 1.08 | 1.21 | <0.001 | 1.14 | 1.08 | 1.21 | <0.001 |
| Obesity (E66) | Not isolated | 426258 | 33276 | | | | | | Reference | | | | | | |
| | Isolated | 42054 | 4070 | 1.29 | 1.25 | 1.33 | <0.001 | 1.10 | 1.06 | 1.14 | <0.001 | 1.03 | 0.99 | 1.06 | 0.113 |
| Renal failure (N17-N19) | Not isolated | 431457 | 34436 | | | | | | Reference | | | | | | |
| | Isolated | 42576 | 4643 | 1.46 | 1.41 | 1.50 | <0.001 | 1.22 | 1.19 | 1.26 | <0.001 | 1.22 | 1.18 | 1.26 | <0.001 |
| Type 2 diabetes (E11) | Not isolated | 426875 | 27226 | | | | | | Reference | | | | | | |
| | Isolated | 41723 | 3865 | 1.51 | 1.46 | 1.56 | <0.001 | 1.23 | 1.18 | 1.27 | <0.001 | 1.21 | 1.17 | 1.25 | <0.001 |

*Note:* athero. = atherosclerosis; CI = confidence interval; CKD = chronic kidney disease; HR = hazard ratio; IHD = ischaemic heart disease; lipoprot. = lipoprotein; MI = myocardial infarction. Time since the baseline assessment (in days) was used as the underlying time axis. Model 1–adjusted for chronological age and sex; Model 2–adjusted for chronological age, sex, ethnicity, highest educational/professional qualification, annual gross household income and Townsend deprivation index; Model 3–adjusted for chronological age, sex, ethnicity, highest educational/professional qualification, annual gross household income, Townsend deprivation index and body fat percentage. *P*-values shown are corrected for multiple testing using the Benjamini-Hochberg procedure (across cardiometabolic outcomes and models). Shaded cells indicate $p < 0.05$.

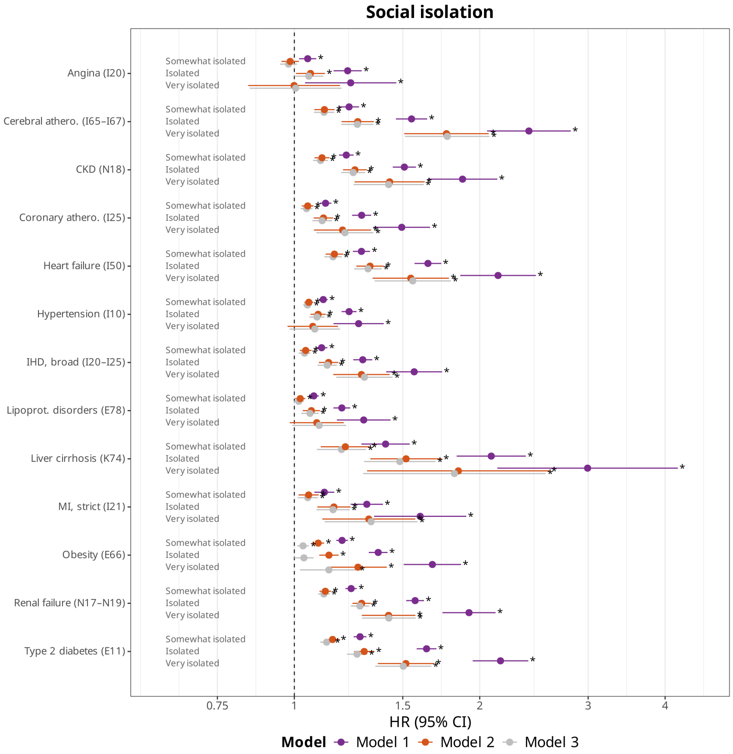


**Figure S14.** Social isolation (ordinal) and cardiometabolic outcomes across adjustment models. Estimates shown are hazard ratios (HR) and 95% confidence intervals from Cox proportional hazards models for incident cardiometabolic outcomes by social isolation (ordinal: not isolated, somewhat isolated, isolated, very isolated). athero. = atherosclerosis; CI = confidence interval; CKD = chronic kidney disease; HR = hazard ratio; IHD = ischaemic heart disease; lipoprot. = lipoprotein; MI = myocardial infarction. Model 1–adjusted for chronological age and sex; Model 2–adjusted for chronological age, sex, ethnicity, highest educational/professional qualification, annual gross household income and Townsend deprivation index; Model 3–adjusted for chronological age, sex, ethnicity, highest educational/professional qualification, annual gross household income, Townsend deprivation index and body fat percentage. Hazard ratios are shown on a log scale. Time since the baseline assessment (in days) was used as the underlying time axis. Asterisks indicate statistically significant associations, after correcting $p$-values for multiple testing using the Benjamini-Hochberg procedure. Sample sizes are reported in Table S20.

**Table S20.** Social isolation and cardiometabolic outcomes

| | | | | Model 1 (adj. age and sex) | | | | Model 2 (full adjustment) | | | | Model 3 (incl. body fat %) | | | |
|---|---|---|---|---|---|---|---|---|---|---|---|---|---|---|---|
| Cardiometabolic outcomes | Social isolation | $N_{total}$ | $N_{incident}$ | HR | 95% CI | | $p$ | HR | 95% CI | | $p$ | HR | 95% CI | | $p$ |
| Angina (I20) | Not isolated | 246991 | 9048 | Reference | | | | | | | | | | | |
| | Somewhat isolated | 174130 | 6458 | 1.05 | 1.02 | 1.09 | 0.003 | 0.98 | 0.95 | 1.02 | 0.350 | 0.98 | 0.95 | 1.01 | 0.198 |
| | Isolated | 38278 | 1633 | 1.22 | 1.16 | 1.29 | <0.001 | 1.06 | 1.01 | 1.12 | 0.031 | 1.06 | 1.00 | 1.11 | 0.053 |
| | Very isolated | 2928 | 134 | 1.23 | 1.04 | 1.46 | 0.018 | 1.00 | 0.84 | 1.19 | 0.993 | 1.00 | 0.85 | 1.19 | 0.964 |
| Cerebral athero. (I65-I67) | Not isolated | 255538 | 6149 | Reference | | | | | | | | | | | |
| | Somewhat isolated | 180654 | 5060 | 1.23 | 1.18 | 1.27 | <0.001 | 1.12 | 1.08 | 1.16 | <0.001 | 1.12 | 1.08 | 1.16 | <0.001 |
| | Isolated | 40104 | 1371 | 1.55 | 1.46 | 1.64 | <0.001 | 1.27 | 1.19 | 1.35 | <0.001 | 1.27 | 1.19 | 1.34 | <0.001 |
| | Very isolated | 3125 | 161 | 2.40 | 2.06 | 2.81 | <0.001 | 1.77 | 1.51 | 2.07 | <0.001 | 1.77 | 1.51 | 2.07 | <0.001 |
| CKD (N18) | Not isolated | 253485 | 11393 | Reference | | | | | | | | | | | |
| | Somewhat isolated | 179102 | 9357 | 1.21 | 1.18 | 1.25 | <0.001 | 1.11 | 1.08 | 1.14 | <0.001 | 1.10 | 1.07 | 1.13 | <0.001 |
| | Isolated | 39696 | 2496 | 1.51 | 1.44 | 1.58 | <0.001 | 1.25 | 1.20 | 1.31 | <0.001 | 1.25 | 1.19 | 1.30 | <0.001 |
| | Very isolated | 3096 | 232 | 1.88 | 1.65 | 2.14 | <0.001 | 1.43 | 1.25 | 1.63 | <0.001 | 1.42 | 1.25 | 1.62 | <0.001 |
| Coronary athero. (I25) | Not isolated | 248835 | 19054 | Reference | | | | | | | | | | | |
| | Somewhat isolated | 175717 | 14411 | 1.12 | 1.10 | 1.15 | <0.001 | 1.05 | 1.03 | 1.07 | <0.001 | 1.05 | 1.02 | 1.07 | <0.001 |
| | Isolated | 38741 | 3596 | 1.29 | 1.24 | 1.33 | <0.001 | 1.12 | 1.08 | 1.16 | <0.001 | 1.11 | 1.07 | 1.15 | <0.001 |
| | Very isolated | 2971 | 349 | 1.49 | 1.34 | 1.66 | <0.001 | 1.20 | 1.08 | 1.33 | 0.001 | 1.21 | 1.09 | 1.34 | <0.001 |
| Heart failure (I50) | Not isolated | 255294 | 8092 | Reference | | | | | | | | | | | |
| | Somewhat isolated | 180410 | 6918 | 1.29 | 1.24 | 1.33 | <0.001 | 1.16 | 1.12 | 1.20 | <0.001 | 1.16 | 1.12 | 1.19 | <0.001 |
| | Isolated | 40000 | 1909 | 1.65 | 1.57 | 1.73 | <0.001 | 1.33 | 1.26 | 1.40 | <0.001 | 1.32 | 1.25 | 1.39 | <0.001 |
| | Very isolated | 3111 | 197 | 2.14 | 1.86 | 2.47 | <0.001 | 1.55 | 1.34 | 1.78 | <0.001 | 1.56 | 1.35 | 1.80 | <0.001 |
| Hypertension (I10) | Not isolated | 191143 | 33782 | Reference | | | | | | | | | | | |
| | Somewhat isolated | 131743 | 24973 | 1.11 | 1.10 | 1.13 | <0.001 | 1.06 | 1.04 | 1.07 | <0.001 | 1.05 | 1.03 | 1.07 | <0.001 |
| | Isolated | 28142 | 5790 | 1.23 | 1.19 | 1.26 | <0.001 | 1.09 | 1.06 | 1.12 | <0.001 | 1.09 | 1.06 | 1.12 | <0.001 |
| | Very isolated | 2077 | 442 | 1.27 | 1.16 | 1.40 | <0.001 | 1.07 | 0.97 | 1.18 | 0.157 | 1.08 | 0.98 | 1.19 | 0.117 |
| IHD, broad (I20-I25) | Not isolated | 243762 | 19261 | Reference | | | | | | | | | | | |
| | Somewhat isolated | 171710 | 14401 | 1.11 | 1.08 | 1.13 | <0.001 | 1.04 | 1.02 | 1.07 | <0.001 | 1.04 | 1.02 | 1.06 | <0.001 |
| | Isolated | 37677 | 3645 | 1.29 | 1.25 | 1.34 | <0.001 | 1.14 | 1.10 | 1.18 | <0.001 | 1.13 | 1.09 | 1.17 | <0.001 |
| | Very isolated | 2862 | 357 | 1.57 | 1.41 | 1.74 | <0.001 | 1.29 | 1.16 | 1.43 | <0.001 | 1.30 | 1.17 | 1.44 | <0.001 |
| Lipoprot. disorders (E78) | Not isolated | 219777 | 26187 | Reference | | | | | | | | | | | |
| | Somewhat isolated | 153870 | 19060 | 1.08 | 1.06 | 1.10 | <0.001 | 1.02 | 1.00 | 1.04 | 0.025 | 1.02 | 1.00 | 1.04 | 0.091 |
| | Isolated | 33394 | 4551 | 1.19 | 1.16 | 1.23 | <0.001 | 1.07 | 1.03 | 1.10 | <0.001 | 1.06 | 1.03 | 1.10 | <0.001 |
| | Very isolated | 2571 | 387 | 1.30 | 1.17 | 1.43 | <0.001 | 1.09 | 0.98 | 1.20 | 0.109 | 1.10 | 0.99 | 1.21 | 0.077 |
| Liver cirrhosis (K74) | Not isolated | 256042 | 961 | Reference | | | | | | | | | | | |
| | Somewhat isolated | 181014 | 925 | 1.41 | 1.29 | 1.54 | <0.001 | 1.21 | 1.10 | 1.33 | <0.001 | 1.19 | 1.09 | 1.31 | <0.001 |
| | Isolated | 40196 | 302 | 2.09 | 1.83 | 2.38 | <0.001 | 1.52 | 1.33 | 1.74 | <0.001 | 1.48 | 1.30 | 1.70 | <0.001 |
| | Very isolated | 3129 | 35 | 2.99 | 2.14 | 4.20 | <0.001 | 1.85 | 1.31 | 2.60 | <0.001 | 1.82 | 1.29 | 2.56 | <0.001 |
| MI, strict (I21) | Not isolated | 250977 | 6467 | Reference | | | | | | | | | | | |
| | Somewhat isolated | 177223 | 4878 | 1.12 | 1.08 | 1.16 | <0.001 | 1.05 | 1.02 | 1.10 | 0.006 | 1.05 | 1.01 | 1.09 | 0.010 |
| | Isolated | 39128 | 1253 | 1.31 | 1.23 | 1.39 | <0.001 | 1.16 | 1.09 | 1.23 | <0.001 | 1.16 | 1.09 | 1.23 | <0.001 |

| | | | | | | | | | | | | | | | |
|---|---|---|---|---|---|---|---|---|---|---|---|---|---|---|---|
| | Very isolated | 3036 | 132 | 1.60 | 1.35 | 1.90 | <0.001 | 1.32 | 1.11 | 1.57 | 0.002 | 1.33 | 1.12 | 1.59 | 0.001 |
| Obesity (E66) | Not isolated | 250083 | 18246 | | | | | | Reference | | | | | | |
| | Somewhat isolated | 176175 | 15030 | 1.20 | 1.17 | 1.22 | <0.001 | 1.09 | 1.07 | 1.12 | <0.001 | 1.03 | 1.01 | 1.06 | 0.004 |
| | Isolated | 39007 | 3729 | 1.37 | 1.32 | 1.42 | <0.001 | 1.14 | 1.10 | 1.18 | <0.001 | 1.04 | 1.00 | 1.07 | 0.056 |
| | Very isolated | 3047 | 341 | 1.68 | 1.51 | 1.87 | <0.001 | 1.27 | 1.14 | 1.41 | <0.001 | 1.14 | 1.02 | 1.27 | 0.021 |
| Renal failure (N17-N19) | Not isolated | 252897 | 18807 | | | | | | Reference | | | | | | |
| | Somewhat isolated | 178560 | 15629 | 1.24 | 1.21 | 1.26 | <0.001 | 1.12 | 1.10 | 1.15 | <0.001 | 1.12 | 1.09 | 1.14 | <0.001 |
| | Isolated | 39502 | 4246 | 1.57 | 1.52 | 1.62 | <0.001 | 1.29 | 1.24 | 1.33 | <0.001 | 1.28 | 1.24 | 1.32 | <0.001 |
| | Very isolated | 3074 | 397 | 1.92 | 1.74 | 2.12 | <0.001 | 1.42 | 1.29 | 1.57 | <0.001 | 1.42 | 1.29 | 1.57 | <0.001 |
| Type 2 diabetes (E11) | Not isolated | 250717 | 14608 | | | | | | Reference | | | | | | |
| | Somewhat isolated | 176158 | 12618 | 1.28 | 1.25 | 1.31 | <0.001 | 1.15 | 1.13 | 1.18 | <0.001 | 1.13 | 1.10 | 1.16 | <0.001 |
| | Isolated | 38748 | 3500 | 1.64 | 1.58 | 1.70 | <0.001 | 1.30 | 1.25 | 1.35 | <0.001 | 1.26 | 1.22 | 1.31 | <0.001 |
| | Very isolated | 2975 | 365 | 2.16 | 1.95 | 2.40 | <0.001 | 1.52 | 1.37 | 1.69 | <0.001 | 1.50 | 1.35 | 1.67 | <0.001 |

*Note:* athero. = atherosclerosis; CI = confidence interval; CKD = chronic kidney disease; HR = hazard ratio; IHD = ischaemic heart disease; lipoprot. = lipoprotein; MI = myocardial infarction. Time since the baseline assessment (in days) was used as the underlying time axis. Model 1–adjusted for chronological age and sex; Model 2–adjusted for chronological age, sex, ethnicity, highest educational/professional qualification, annual gross household income and Townsend deprivation index; Model 3–adjusted for chronological age, sex, ethnicity, highest educational/professional qualification, annual gross household income, Townsend deprivation index and body fat percentage. *P*-values shown are corrected for multiple testing using the Benjamini-Hochberg procedure (across cardiometabolic outcomes and models). Shaded cells indicate $p < 0.05$.

### Loneliness/social isolation and cardiometabolic outcomes

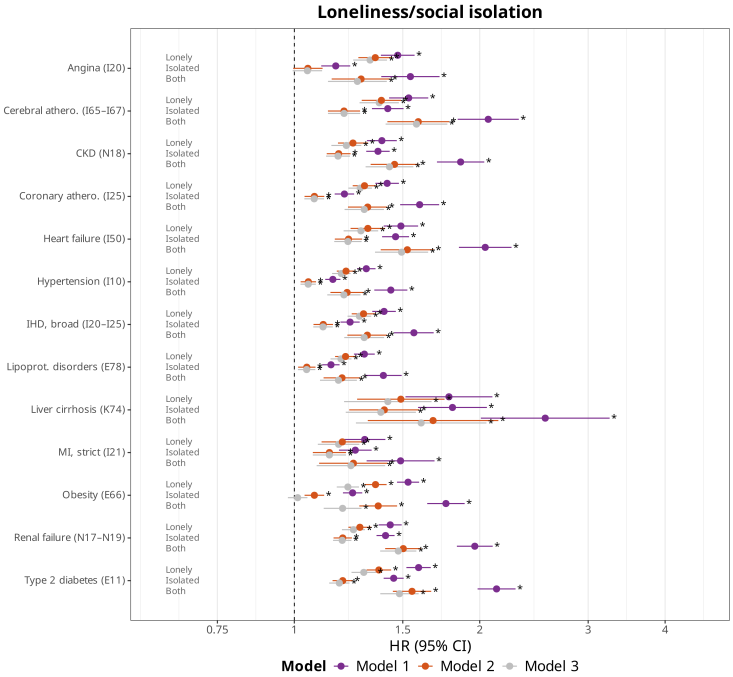


**Figure S15.** Cross-classification of loneliness and social isolation and cardiometabolic outcomes across adjustment models. Estimates shown are hazard ratios (HR) and 95% confidence intervals from Cox proportional hazards models for incident cardiometabolic outcomes by the cross-classification of loneliness and social isolation (neither, lonely, isolated, both). athero. = atherosclerosis; CI = confidence interval; CKD = chronic kidney disease; HR = hazard ratio; IHD = ischaemic heart disease; lipoprot. = lipoprotein; MI = myocardial infarction. Model 1–adjusted for chronological age and sex; Model 2–adjusted for chronological age, sex, ethnicity, highest educational/professional qualification, annual gross household income and Townsend deprivation index; Model 3–adjusted for chronological age, sex, ethnicity, highest educational/professional qualification, annual gross household income, Townsend deprivation index and body fat percentage. Hazard ratios are shown on a log scale. Time since the baseline assessment (in days) was used as the underlying time axis. Asterisks indicate statistically significant associations, after correcting $p$-values for multiple testing using the Benjamini-Hochberg procedure. Sample sizes are reported in Table S21.

**Table S21.** Loneliness/social isolation and cardiometabolic outcomes

| | | | | Model 1 (adj. age and sex) | | | | Model 2 (full adjustment) | | | | Model 3 (incl. body fat %) | | | |
|---|---|---|---|---|---|---|---|---|---|---|---|---|---|---|---|
| Cardiometabolic outcomes | Loneliness/isolation | $N_{total}$ | $N_{incident}$ | HR | 95% CI | | $p$ | HR | 95% CI | | $p$ | HR | 95% CI | | $p$ |
| Angina (I20) | Neither | 399943 | 14469 | | | | | | Reference | | | | | | |
| | Lonely | 21178 | 1037 | 1.47 | 1.38 | 1.57 | <0.001 | 1.35 | 1.27 | 1.44 | <0.001 | 1.33 | 1.25 | 1.41 | <0.001 |
| | Isolated | 34999 | 1436 | 1.17 | 1.11 | 1.23 | <0.001 | 1.05 | 1.00 | 1.11 | 0.073 | 1.05 | 0.99 | 1.11 | 0.082 |
| | Both | 6207 | 331 | 1.54 | 1.38 | 1.72 | <0.001 | 1.28 | 1.15 | 1.43 | <0.001 | 1.27 | 1.13 | 1.41 | <0.001 |
| Cerebral athero. (I65-I67) | Neither | 413834 | 10438 | | | | | | Reference | | | | | | |
| | Lonely | 22358 | 771 | 1.53 | 1.43 | 1.65 | <0.001 | 1.38 | 1.29 | 1.49 | <0.001 | 1.37 | 1.28 | 1.48 | <0.001 |
| | Isolated | 36573 | 1229 | 1.42 | 1.34 | 1.50 | <0.001 | 1.20 | 1.13 | 1.28 | <0.001 | 1.20 | 1.13 | 1.28 | <0.001 |
| | Both | 6656 | 303 | 2.06 | 1.84 | 2.31 | <0.001 | 1.59 | 1.42 | 1.78 | <0.001 | 1.58 | 1.41 | 1.77 | <0.001 |
| CKD (N18) | Neither | 410420 | 19433 | | | | | | Reference | | | | | | |
| | Lonely | 22167 | 1317 | 1.39 | 1.31 | 1.47 | <0.001 | 1.25 | 1.18 | 1.32 | <0.001 | 1.21 | 1.15 | 1.28 | <0.001 |
| | Isolated | 36211 | 2224 | 1.37 | 1.31 | 1.43 | <0.001 | 1.18 | 1.13 | 1.23 | <0.001 | 1.18 | 1.13 | 1.23 | <0.001 |
| | Both | 6581 | 504 | 1.86 | 1.70 | 2.03 | <0.001 | 1.45 | 1.33 | 1.59 | <0.001 | 1.43 | 1.31 | 1.56 | <0.001 |
| Coronary athero. (I25) | Neither | 403054 | 31340 | | | | | | Reference | | | | | | |
| | Lonely | 21498 | 2125 | 1.41 | 1.35 | 1.48 | <0.001 | 1.30 | 1.24 | 1.36 | <0.001 | 1.28 | 1.22 | 1.34 | <0.001 |
| | Isolated | 35396 | 3205 | 1.21 | 1.16 | 1.25 | <0.001 | 1.08 | 1.04 | 1.12 | <0.001 | 1.08 | 1.04 | 1.12 | <0.001 |
| | Both | 6316 | 740 | 1.60 | 1.49 | 1.72 | <0.001 | 1.32 | 1.22 | 1.42 | <0.001 | 1.30 | 1.21 | 1.40 | <0.001 |
| Heart failure (I50) | Neither | 413386 | 14016 | | | | | | Reference | | | | | | |
| | Lonely | 22318 | 994 | 1.49 | 1.40 | 1.59 | <0.001 | 1.32 | 1.23 | 1.40 | <0.001 | 1.28 | 1.20 | 1.37 | <0.001 |
| | Isolated | 36482 | 1697 | 1.46 | 1.39 | 1.54 | <0.001 | 1.22 | 1.16 | 1.29 | <0.001 | 1.22 | 1.16 | 1.29 | <0.001 |
| | Both | 6629 | 409 | 2.04 | 1.85 | 2.25 | <0.001 | 1.53 | 1.38 | 1.69 | <0.001 | 1.49 | 1.35 | 1.65 | <0.001 |
| Hypertension (I10) | Neither | 307098 | 55332 | | | | | | Reference | | | | | | |
| | Lonely | 15788 | 3423 | 1.31 | 1.26 | 1.35 | <0.001 | 1.21 | 1.17 | 1.26 | <0.001 | 1.19 | 1.15 | 1.23 | <0.001 |
| | Isolated | 25861 | 5208 | 1.15 | 1.12 | 1.19 | <0.001 | 1.05 | 1.02 | 1.08 | <0.001 | 1.05 | 1.02 | 1.08 | <0.001 |
| | Both | 4358 | 1024 | 1.43 | 1.35 | 1.53 | <0.001 | 1.22 | 1.14 | 1.30 | <0.001 | 1.20 | 1.13 | 1.28 | <0.001 |
| IHD, broad (I20-I25) | Neither | 394689 | 31549 | | | | | | Reference | | | | | | |
| | Lonely | 20783 | 2113 | 1.40 | 1.34 | 1.46 | <0.001 | 1.30 | 1.24 | 1.35 | <0.001 | 1.28 | 1.22 | 1.33 | <0.001 |
| | Isolated | 34468 | 3283 | 1.23 | 1.19 | 1.28 | <0.001 | 1.11 | 1.07 | 1.16 | <0.001 | 1.11 | 1.07 | 1.15 | <0.001 |
| | Both | 6071 | 719 | 1.56 | 1.45 | 1.68 | <0.001 | 1.31 | 1.22 | 1.42 | <0.001 | 1.30 | 1.21 | 1.40 | <0.001 |
| Lipoprot. disorders (E78) | Neither | 354905 | 42547 | | | | | | Reference | | | | | | |
| | Lonely | 18742 | 2700 | 1.30 | 1.25 | 1.35 | <0.001 | 1.21 | 1.16 | 1.26 | <0.001 | 1.19 | 1.14 | 1.24 | <0.001 |
| | Isolated | 30614 | 4102 | 1.15 | 1.11 | 1.18 | <0.001 | 1.05 | 1.01 | 1.08 | 0.005 | 1.05 | 1.01 | 1.08 | 0.006 |
| | Both | 5351 | 836 | 1.39 | 1.30 | 1.49 | <0.001 | 1.20 | 1.12 | 1.28 | <0.001 | 1.18 | 1.10 | 1.26 | <0.001 |
| Liver cirrhosis (K74) | Neither | 414656 | 1727 | | | | | | Reference | | | | | | |
| | Lonely | 22400 | 159 | 1.78 | 1.52 | 2.10 | <0.001 | 1.49 | 1.26 | 1.75 | <0.001 | 1.42 | 1.20 | 1.67 | <0.001 |
| | Isolated | 36652 | 268 | 1.81 | 1.59 | 2.05 | <0.001 | 1.40 | 1.23 | 1.60 | <0.001 | 1.38 | 1.21 | 1.58 | <0.001 |
| | Both | 6673 | 69 | 2.56 | 2.01 | 3.25 | <0.001 | 1.68 | 1.32 | 2.14 | <0.001 | 1.61 | 1.26 | 2.05 | <0.001 |
| MI, strict (I21) | Neither | 406455 | 10660 | | | | | | Reference | | | | | | |
| | Lonely | 21745 | 685 | 1.30 | 1.20 | 1.41 | <0.001 | 1.20 | 1.11 | 1.29 | <0.001 | 1.18 | 1.09 | 1.28 | <0.001 |

| | | | | | | | | | | | | | | | |
|---|---|---|---|---|---|---|---|---|---|---|---|---|---|---|---|
| | Isolated | 35758 | 1141 | 1.26 | 1.18 | 1.34 | <0.001 | 1.14 | 1.07 | 1.21 | <0.001 | 1.14 | 1.07 | 1.21 | <0.001 |
| | Both | 6406 | 244 | 1.49 | 1.31 | 1.69 | <0.001 | 1.25 | 1.10 | 1.42 | <0.001 | 1.24 | 1.09 | 1.40 | 0.001 |
| Obesity (E66) | Neither | 404654 | 30848 | Reference | | | | | | | | | | | |
| | Lonely | 21604 | 2428 | 1.53 | 1.47 | 1.59 | <0.001 | 1.35 | 1.30 | 1.41 | <0.001 | 1.22 | 1.17 | 1.27 | <0.001 |
| | Isolated | 35622 | 3265 | 1.24 | 1.20 | 1.29 | <0.001 | 1.08 | 1.04 | 1.12 | <0.001 | 1.01 | 0.98 | 1.05 | 0.504 |
| | Both | 6432 | 805 | 1.76 | 1.64 | 1.89 | <0.001 | 1.37 | 1.27 | 1.47 | <0.001 | 1.20 | 1.12 | 1.29 | <0.001 |
| Renal failure (N17-N19) | Neither | 409370 | 32195 | Reference | | | | | | | | | | | |
| | Lonely | 22087 | 2241 | 1.43 | 1.37 | 1.49 | <0.001 | 1.28 | 1.22 | 1.33 | <0.001 | 1.25 | 1.19 | 1.30 | <0.001 |
| | Isolated | 36043 | 3763 | 1.41 | 1.36 | 1.45 | <0.001 | 1.20 | 1.16 | 1.24 | <0.001 | 1.20 | 1.16 | 1.24 | <0.001 |
| | Both | 6533 | 880 | 1.96 | 1.84 | 2.10 | <0.001 | 1.50 | 1.40 | 1.61 | <0.001 | 1.47 | 1.38 | 1.58 | <0.001 |
| Type 2 diabetes (E11) | Neither | 405296 | 25233 | Reference | | | | | | | | | | | |
| | Lonely | 21579 | 1993 | 1.59 | 1.52 | 1.67 | <0.001 | 1.37 | 1.31 | 1.44 | <0.001 | 1.30 | 1.24 | 1.36 | <0.001 |
| | Isolated | 35374 | 3078 | 1.45 | 1.40 | 1.51 | <0.001 | 1.20 | 1.15 | 1.24 | <0.001 | 1.18 | 1.14 | 1.23 | <0.001 |
| | Both | 6349 | 787 | 2.13 | 1.98 | 2.29 | <0.001 | 1.55 | 1.45 | 1.67 | <0.001 | 1.48 | 1.38 | 1.59 | <0.001 |

*Note:* athero. = atherosclerosis; CI = confidence interval; CKD = chronic kidney disease; HR = hazard ratio; IHD = ischaemic heart disease; lipoprot. = lipoprotein; MI = myocardial infarction. Time since the baseline assessment (in days) was used as the underlying time axis. Model 1–adjusted for chronological age and sex; Model 2–adjusted for chronological age, sex, ethnicity, highest educational/professional qualification, annual gross household income and Townsend deprivation index; Model 3–adjusted for chronological age, sex, ethnicity, highest educational/professional qualification, annual gross household income, Townsend deprivation index and body fat percentage. *P*-values shown are corrected for multiple testing using the Benjamini-Hochberg procedure (across cardiometabolic outcomes and models). Shaded cells indicate $p < 0.05$.

### Proportional hazards assumption tests

**Table S22.** Schoenfeld residual tests of the proportional hazards assumption

| | | Model 1 (adj. age and sex) | | Model 2 (full adjustment) | | Model 3 (incl. body fat %) | |
|---|---|---|---|---|---|---|---|
| Exposure | Cardiometabolic outcomes | Exposure $p$ | Global $p$ | Exposure $p$ | Global $p$ | Exposure $p$ | Global $p$ |
| MileAge delta | Angina (I20) | 0.374 | <0.001 | 0.390 | 0.001 | 0.402 | <0.001 |
| | Cerebral athero. (I65-I67) | 0.641 | 0.015 | 0.664 | 0.054 | 0.681 | 0.064 |
| | CKD (N18) | <0.001 | <0.001 | <0.001 | <0.001 | <0.001 | <0.001 |
| | Coronary athero. (I25) | <0.001 | <0.001 | <0.001 | <0.001 | <0.001 | <0.001 |
| | Heart failure (I50) | <0.001 | <0.001 | <0.001 | 0.009 | <0.001 | 0.007 |
| | Hypertension (I10) | <0.001 | <0.001 | <0.001 | <0.001 | <0.001 | <0.001 |
| | IHD, broad (I20-I25) | 0.173 | <0.001 | 0.179 | <0.001 | 0.186 | <0.001 |
| | Lipoprot. disorders (E78) | <0.001 | <0.001 | <0.001 | <0.001 | <0.001 | <0.001 |
| | Liver cirrhosis (K74) | 0.156 | 0.051 | 0.235 | 0.628 | 0.247 | 0.603 |
| | MI, strict (I21) | 0.366 | <0.001 | 0.353 | <0.001 | 0.350 | <0.001 |
| | Obesity (E66) | 0.001 | <0.001 | 0.002 | <0.001 | 0.044 | <0.001 |
| | Renal failure (N17-N19) | <0.001 | <0.001 | <0.001 | <0.001 | <0.001 | <0.001 |
| | Type 2 diabetes (E11) | <0.001 | <0.001 | <0.001 | <0.001 | <0.001 | <0.001 |
| MMPS | Angina (I20) | <0.001 | <0.001 | <0.001 | <0.001 | <0.001 | <0.001 |
| | Cerebral athero. (I65-I67) | <0.001 | <0.001 | <0.001 | 0.004 | <0.001 | 0.002 |
| | CKD (N18) | <0.001 | <0.001 | <0.001 | <0.001 | <0.001 | <0.001 |
| | Coronary athero. (I25) | <0.001 | <0.001 | <0.001 | <0.001 | <0.001 | <0.001 |
| | Heart failure (I50) | <0.001 | <0.001 | <0.001 | <0.001 | <0.001 | <0.001 |
| | Hypertension (I10) | <0.001 | <0.001 | <0.001 | <0.001 | <0.001 | <0.001 |
| | IHD, broad (I20-I25) | <0.001 | <0.001 | <0.001 | <0.001 | <0.001 | <0.001 |
| | Lipoprot. disorders (E78) | <0.001 | <0.001 | <0.001 | <0.001 | <0.001 | <0.001 |
| | Liver cirrhosis (K74) | 0.004 | 0.005 | 0.005 | 0.226 | 0.002 | 0.039 |
| | MI, strict (I21) | 0.105 | <0.001 | 0.104 | <0.001 | 0.086 | <0.001 |
| | Obesity (E66) | 0.001 | <0.001 | 0.001 | <0.001 | <0.001 | <0.001 |
| | Renal failure (N17-N19) | <0.001 | <0.001 | <0.001 | <0.001 | <0.001 | <0.001 |
| | Type 2 diabetes (E11) | <0.001 | <0.001 | <0.001 | <0.001 | <0.001 | <0.001 |
| Loneliness (binary) | Angina (I20) | 0.211 | <0.001 | 0.224 | <0.001 | 0.225 | <0.001 |
| | Cerebral athero. (I65-I67) | 0.522 | <0.001 | 0.550 | <0.001 | 0.552 | <0.001 |
| | CKD (N18) | 0.140 | <0.001 | 0.131 | <0.001 | 0.124 | <0.001 |
| | Coronary athero. (I25) | 0.040 | <0.001 | 0.048 | <0.001 | 0.051 | <0.001 |
| | Heart failure (I50) | 0.004 | <0.001 | 0.005 | <0.001 | 0.006 | <0.001 |
| | Hypertension (I10) | 0.282 | <0.001 | 0.314 | <0.001 | 0.381 | <0.001 |
| | IHD, broad (I20-I25) | 0.454 | <0.001 | 0.485 | <0.001 | 0.494 | <0.001 |
| | Lipoprot. disorders (E78) | 0.014 | <0.001 | 0.017 | <0.001 | 0.018 | <0.001 |
| | Liver cirrhosis (K74) | 0.921 | 0.401 | 0.909 | 0.049 | 0.908 | 0.002 |
| | MI, strict (I21) | 0.930 | <0.001 | 0.935 | <0.001 | 0.940 | <0.001 |
| | Obesity (E66) | 0.001 | <0.001 | 0.001 | <0.001 | 0.012 | <0.001 |
| | Renal failure (N17-N19) | 0.751 | <0.001 | 0.805 | <0.001 | 0.836 | <0.001 |
| | Type 2 diabetes (E11) | <0.001 | <0.001 | <0.001 | <0.001 | 0.002 | <0.001 |
| Loneliness (ordinal) | Angina (I20) | 0.439 | <0.001 | 0.462 | <0.001 | 0.464 | <0.001 |
| | Cerebral athero. (I65-I67) | <0.001 | <0.001 | 0.001 | <0.001 | 0.001 | <0.001 |
| | CKD (N18) | 0.334 | <0.001 | 0.311 | <0.001 | 0.298 | <0.001 |
| | Coronary athero. (I25) | 0.110 | <0.001 | 0.133 | <0.001 | 0.140 | <0.001 |
| | Heart failure (I50) | <0.001 | <0.001 | 0.001 | <0.001 | 0.001 | <0.001 |
| | Hypertension (I10) | 0.225 | <0.001 | 0.265 | <0.001 | 0.294 | <0.001 |
| | IHD, broad (I20-I25) | 0.467 | <0.001 | 0.513 | <0.001 | 0.523 | <0.001 |
| | Lipoprot. disorders (E78) | 0.007 | <0.001 | 0.010 | <0.001 | 0.011 | <0.001 |
| | Liver cirrhosis (K74) | 0.221 | 0.200 | 0.230 | 0.036 | 0.230 | 0.001 |
| | MI, strict (I21) | 0.636 | <0.001 | 0.647 | <0.001 | 0.642 | <0.001 |
| | Obesity (E66) | <0.001 | <0.001 | <0.001 | <0.001 | 0.007 | <0.001 |
| | Renal failure (N17-N19) | 0.799 | <0.001 | 0.863 | <0.001 | 0.876 | <0.001 |
| | Type 2 diabetes (E11) | <0.001 | <0.001 | <0.001 | <0.001 | 0.003 | <0.001 |
| Social isolation (binary) | Angina (I20) | 0.275 | <0.001 | 0.315 | <0.001 | 0.302 | <0.001 |
| | Cerebral athero. (I65-I67) | 0.018 | <0.001 | 0.024 | <0.001 | 0.023 | <0.001 |
| | CKD (N18) | 0.959 | <0.001 | 0.910 | <0.001 | 0.926 | <0.001 |
| | Coronary athero. (I25) | 0.019 | <0.001 | 0.030 | <0.001 | 0.027 | <0.001 |
| | Heart failure (I50) | <0.001 | <0.001 | <0.001 | <0.001 | <0.001 | <0.001 |
| | Hypertension (I10) | 0.001 | <0.001 | 0.003 | <0.001 | 0.003 | <0.001 |
| | IHD, broad (I20-I25) | 0.206 | <0.001 | 0.262 | <0.001 | 0.249 | <0.001 |
| | Lipoprot. disorders (E78) | 0.039 | <0.001 | 0.057 | <0.001 | 0.053 | <0.001 |
| | Liver cirrhosis (K74) | 0.990 | 0.398 | 0.956 | 0.047 | 0.973 | 0.002 |

| | | | | | | | |
|---|---|---|---|---|---|---|---|
| | MI, strict (I21) | 0.092 | <0.001 | 0.110 | <0.001 | 0.105 | <0.001 |
| | Obesity (E66) | 0.034 | <0.001 | 0.050 | <0.001 | 0.120 | <0.001 |
| | Renal failure (N17-N19) | 0.691 | <0.001 | 0.513 | <0.001 | 0.512 | <0.001 |
| | Type 2 diabetes (E11) | 0.013 | <0.001 | 0.020 | <0.001 | 0.036 | <0.001 |
| Social isolation (ordinal) | Angina (I20) | 0.113 | <0.001 | 0.142 | <0.001 | 0.143 | <0.001 |
| | Cerebral athero. (I65-I67) | 0.005 | <0.001 | 0.009 | <0.001 | 0.009 | <0.001 |
| | CKD (N18) | 0.895 | <0.001 | 0.877 | <0.001 | 0.859 | <0.001 |
| | Coronary athero. (I25) | 0.052 | <0.001 | 0.085 | <0.001 | 0.079 | <0.001 |
| | Heart failure (I50) | <0.001 | <0.001 | <0.001 | <0.001 | <0.001 | <0.001 |
| | Hypertension (I10) | 0.001 | <0.001 | 0.004 | <0.001 | 0.004 | <0.001 |
| | IHD, broad (I20-I25) | 0.297 | <0.001 | 0.398 | <0.001 | 0.397 | <0.001 |
| | Lipoprot. disorders (E78) | 0.009 | <0.001 | 0.016 | <0.001 | 0.016 | <0.001 |
| | Liver cirrhosis (K74) | 0.369 | 0.310 | 0.398 | 0.048 | 0.393 | 0.002 |
| | MI, strict (I21) | 0.173 | <0.001 | 0.208 | <0.001 | 0.208 | <0.001 |
| | Obesity (E66) | 0.004 | <0.001 | 0.008 | <0.001 | 0.073 | <0.001 |
| | Renal failure (N17-N19) | 0.578 | <0.001 | 0.533 | <0.001 | 0.501 | <0.001 |
| | Type 2 diabetes (E11) | 0.003 | <0.001 | 0.007 | <0.001 | 0.017 | <0.001 |
| Loneliness/isolation | Angina (I20) | 0.231 | <0.001 | 0.247 | <0.001 | 0.239 | <0.001 |
| | Cerebral athero. (I65-I67) | 0.131 | <0.001 | 0.163 | <0.001 | 0.157 | <0.001 |
| | CKD (N18) | 0.156 | <0.001 | 0.146 | <0.001 | 0.132 | <0.001 |
| | Coronary athero. (I25) | 0.033 | <0.001 | 0.048 | <0.001 | 0.046 | <0.001 |
| | Heart failure (I50) | <0.001 | <0.001 | <0.001 | <0.001 | <0.001 | <0.001 |
| | Hypertension (I10) | 0.015 | <0.001 | 0.026 | <0.001 | 0.026 | <0.001 |
| | IHD, broad (I20-I25) | 0.122 | <0.001 | 0.140 | <0.001 | 0.129 | <0.001 |
| | Lipoprot. disorders (E78) | 0.027 | <0.001 | 0.039 | <0.001 | 0.039 | <0.001 |
| | Liver cirrhosis (K74) | 0.671 | 0.489 | 0.680 | 0.060 | 0.692 | 0.003 |
| | MI, strict (I21) | 0.226 | <0.001 | 0.250 | <0.001 | 0.240 | <0.001 |
| | Obesity (E66) | 0.002 | <0.001 | 0.002 | <0.001 | 0.025 | <0.001 |
| | Renal failure (N17-N19) | 0.611 | <0.001 | 0.518 | <0.001 | 0.490 | <0.001 |
| | Type 2 diabetes (E11) | 0.002 | <0.001 | 0.002 | <0.001 | 0.007 | <0.001 |

*Note:* Values are $p$-values from Schoenfeld residual tests (Kaplan-Meier time transformation): the exposure-specific test (factor exposures tested jointly across levels) and the global test across all model terms. Exposure-specific $p$-values $< 0.1$ were taken as evidence of non-proportionality and followed up in models allowing time-varying effects. $P$-values are not corrected for multiple testing. For liver cirrhosis, Models 2 and 3 for MileAge delta and the MMPS could not be tested with the full covariate coding and were refitted with ethnicity coded as White versus non-White, excluding participants with missing covariate data. athero. = atherosclerosis; CKD = chronic kidney disease; IHD = ischaemic heart disease; lipoprot. = lipoprotein; MI = myocardial infarction; MMPS = Metabolomic Mortality Profile Score. Time since the baseline assessment (in days) was used as the underlying time axis. Model 1–adjusted for chronological age and sex; Model 2–adjusted for chronological age, sex, ethnicity, highest educational/professional qualification, annual gross household income and Townsend deprivation index; Model 3–adjusted for chronological age, sex, ethnicity, highest educational/professional qualification, annual gross household income, Townsend deprivation index and body fat percentage.

### Time-varying hazard ratios

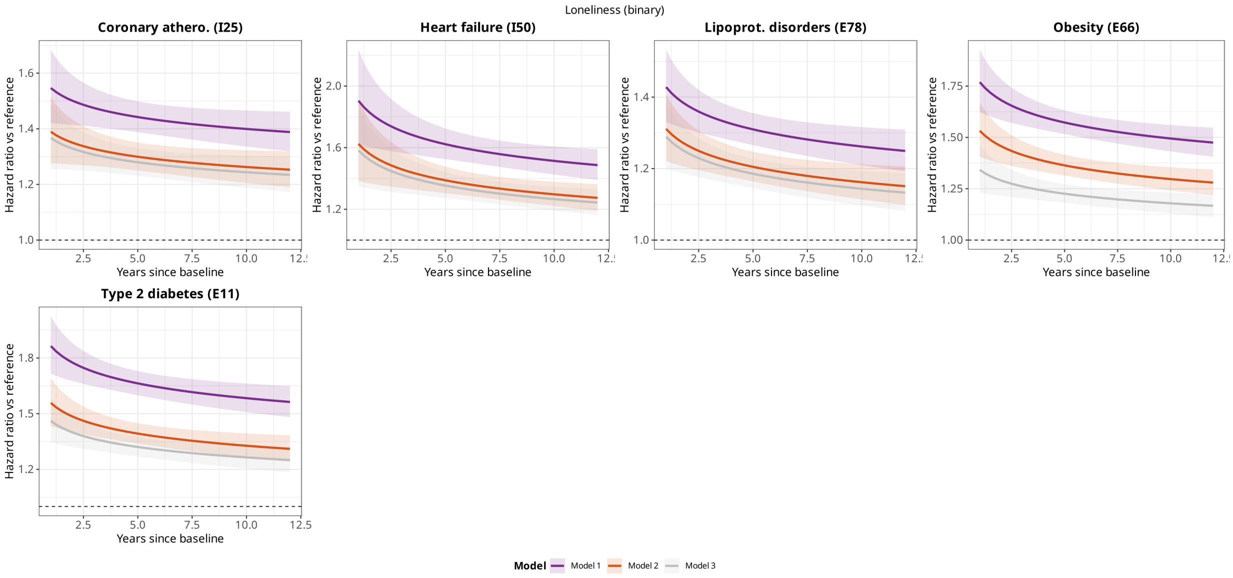


**Figure S16.** Time-varying hazard ratios for loneliness (binary) and cardiometabolic outcomes across adjustment models. Estimates shown are hazard ratios (HR) and 95% confidence intervals over follow-up from Cox proportional hazards models including an interaction between loneliness (yes/no) and log-transformed follow-up time, for incident cardiometabolic outcomes with evidence of non-proportional hazards (exposure-specific Schoenfeld $p < 0.1$). Shaded areas indicate 95% confidence intervals and the dashed line indicates a hazard ratio of 1. athero. = atherosclerosis; CI = confidence interval; HR = hazard ratio; lipoprot. = lipoprotein. Model 1–adjusted for chronological age and sex; Model 2–adjusted for chronological age, sex, ethnicity, highest educational/professional qualification, annual gross household income and Townsend deprivation index; Model 3–adjusted for chronological age, sex, ethnicity, highest educational/professional qualification, annual gross household income, Townsend deprivation index and body fat percentage. Time since the baseline assessment (in days) was used as the underlying time axis. Hazard ratios at 2, 5 and 10 years for all exposures are reported in Table S23. Sample sizes are reported in Table S17.

**Table S23.** Time-varying hazard ratios for models with evidence of non-proportional hazards

| | | | | Proportional hazards model | | | 2 years | | | 5 years | | | 10 years | | | |
|---|---|---|---|---|---|---|---|---|---|---|---|---|---|---|---|---|
| Cardiometabolic outcomes | Exposure level | Model | Schoenfeld $p$ | HR | 95% CI | | HR | 95% CI | | HR | 95% CI | | HR | 95% CI | | Time interaction $p$ |
| **MileAge delta** | | | | | | | | | | | | | | | | |
| CKD (N18) | Per SD | Model 1 | <0.001 | 1.50 | 1.47 | 1.53 | 1.63 | 1.57 | 1.70 | 1.53 | 1.49 | 1.56 | 1.45 | 1.42 | 1.49 | <0.001 |
| | Per SD | Model 2 | <0.001 | 1.49 | 1.46 | 1.53 | 1.62 | 1.56 | 1.69 | 1.52 | 1.49 | 1.56 | 1.45 | 1.42 | 1.49 | <0.001 |
| | Per SD | Model 3 | <0.001 | 1.45 | 1.41 | 1.48 | 1.57 | 1.51 | 1.63 | 1.47 | 1.44 | 1.51 | 1.41 | 1.37 | 1.44 | <0.001 |
| Coronary athero. (I25) | Per SD | Model 1 | <0.001 | 1.16 | 1.14 | 1.18 | 1.20 | 1.17 | 1.23 | 1.16 | 1.14 | 1.18 | 1.14 | 1.12 | 1.16 | 0.001 |
| | Per SD | Model 2 | <0.001 | 1.16 | 1.14 | 1.18 | 1.20 | 1.17 | 1.23 | 1.16 | 1.14 | 1.18 | 1.14 | 1.12 | 1.16 | 0.001 |
| | Per SD | Model 3 | <0.001 | 1.12 | 1.11 | 1.14 | 1.16 | 1.13 | 1.19 | 1.13 | 1.11 | 1.15 | 1.11 | 1.08 | 1.13 | 0.001 |
| Heart failure (I50) | Per SD | Model 1 | <0.001 | 1.30 | 1.27 | 1.33 | 1.43 | 1.35 | 1.52 | 1.34 | 1.30 | 1.38 | 1.28 | 1.24 | 1.31 | <0.001 |
| | Per SD | Model 2 | <0.001 | 1.29 | 1.26 | 1.33 | 1.42 | 1.34 | 1.50 | 1.33 | 1.30 | 1.37 | 1.27 | 1.24 | 1.31 | <0.001 |
| | Per SD | Model 3 | <0.001 | 1.24 | 1.21 | 1.27 | 1.36 | 1.28 | 1.44 | 1.28 | 1.24 | 1.32 | 1.22 | 1.19 | 1.25 | <0.001 |
| Hypertension (I10) | Per SD | Model 1 | <0.001 | 1.11 | 1.10 | 1.13 | 1.15 | 1.13 | 1.17 | 1.12 | 1.11 | 1.13 | 1.10 | 1.08 | 1.11 | <0.001 |
| | Per SD | Model 2 | <0.001 | 1.12 | 1.10 | 1.13 | 1.15 | 1.13 | 1.17 | 1.12 | 1.11 | 1.14 | 1.10 | 1.09 | 1.12 | <0.001 |
| | Per SD | Model 3 | <0.001 | 1.08 | 1.06 | 1.09 | 1.11 | 1.09 | 1.13 | 1.08 | 1.07 | 1.10 | 1.06 | 1.05 | 1.08 | <0.001 |
| Lipoprot. disorders (E78) | Per SD | Model 1 | <0.001 | 1.20 | 1.18 | 1.21 | 1.25 | 1.23 | 1.28 | 1.20 | 1.19 | 1.22 | 1.17 | 1.15 | 1.19 | <0.001 |
| | Per SD | Model 2 | <0.001 | 1.20 | 1.18 | 1.22 | 1.26 | 1.23 | 1.28 | 1.21 | 1.19 | 1.22 | 1.17 | 1.15 | 1.19 | <0.001 |
| | Per SD | Model 3 | <0.001 | 1.17 | 1.15 | 1.18 | 1.22 | 1.20 | 1.25 | 1.17 | 1.16 | 1.19 | 1.14 | 1.12 | 1.16 | <0.001 |
| Obesity (E66) | Per SD | Model 1 | 0.001 | 1.25 | 1.23 | 1.27 | 1.31 | 1.28 | 1.35 | 1.26 | 1.24 | 1.29 | 1.23 | 1.21 | 1.25 | <0.001 |
| | Per SD | Model 2 | 0.002 | 1.25 | 1.23 | 1.27 | 1.31 | 1.27 | 1.34 | 1.26 | 1.24 | 1.28 | 1.22 | 1.20 | 1.24 | <0.001 |
| | Per SD | Model 3 | 0.044 | 1.05 | 1.04 | 1.07 | 1.09 | 1.06 | 1.12 | 1.06 | 1.04 | 1.08 | 1.04 | 1.02 | 1.06 | 0.002 |
| Renal failure (N17-N19) | Per SD | Model 1 | <0.001 | 1.34 | 1.32 | 1.36 | 1.50 | 1.45 | 1.56 | 1.38 | 1.36 | 1.41 | 1.30 | 1.28 | 1.32 | <0.001 |
| | Per SD | Model 2 | <0.001 | 1.33 | 1.31 | 1.36 | 1.49 | 1.45 | 1.55 | 1.38 | 1.35 | 1.40 | 1.30 | 1.27 | 1.32 | <0.001 |
| | Per SD | Model 3 | <0.001 | 1.29 | 1.27 | 1.31 | 1.44 | 1.39 | 1.49 | 1.33 | 1.30 | 1.35 | 1.25 | 1.23 | 1.27 | <0.001 |
| Type 2 diabetes (E11) | Per SD | Model 1 | <0.001 | 1.54 | 1.51 | 1.57 | 1.74 | 1.69 | 1.80 | 1.57 | 1.54 | 1.60 | 1.45 | 1.42 | 1.48 | <0.001 |
| | Per SD | Model 2 | <0.001 | 1.53 | 1.50 | 1.56 | 1.72 | 1.67 | 1.78 | 1.56 | 1.53 | 1.59 | 1.45 | 1.41 | 1.48 | <0.001 |
| | Per SD | Model 3 | <0.001 | 1.39 | 1.37 | 1.42 | 1.56 | 1.51 | 1.61 | 1.42 | 1.39 | 1.44 | 1.32 | 1.29 | 1.35 | <0.001 |
| **MMPS** | | | | | | | | | | | | | | | | |
| Angina (I20) | Per SD | Model 1 | <0.001 | 1.39 | 1.36 | 1.41 | 1.44 | 1.40 | 1.48 | 1.39 | 1.36 | 1.42 | 1.35 | 1.31 | 1.38 | <0.001 |
| | Per SD | Model 2 | <0.001 | 1.33 | 1.31 | 1.36 | 1.39 | 1.35 | 1.43 | 1.34 | 1.31 | 1.36 | 1.29 | 1.26 | 1.33 | <0.001 |
| | Per SD | Model 3 | <0.001 | 1.27 | 1.25 | 1.30 | 1.33 | 1.29 | 1.37 | 1.27 | 1.25 | 1.30 | 1.23 | 1.20 | 1.27 | <0.001 |
| Cerebral athero. (I65-I67) | Per SD | Model 1 | <0.001 | 1.49 | 1.46 | 1.52 | 1.63 | 1.56 | 1.70 | 1.53 | 1.49 | 1.57 | 1.46 | 1.42 | 1.49 | <0.001 |
| | Per SD | Model 2 | <0.001 | 1.43 | 1.40 | 1.46 | 1.57 | 1.50 | 1.63 | 1.47 | 1.43 | 1.51 | 1.40 | 1.37 | 1.44 | <0.001 |
| | Per SD | Model 3 | <0.001 | 1.42 | 1.38 | 1.45 | 1.55 | 1.49 | 1.62 | 1.46 | 1.42 | 1.49 | 1.39 | 1.35 | 1.42 | <0.001 |
| CKD (N18) | Per SD | Model 1 | <0.001 | 1.88 | 1.85 | 1.91 | 1.87 | 1.83 | 1.92 | 1.88 | 1.85 | 1.91 | 1.89 | 1.85 | 1.92 | 0.666 |
| | Per SD | Model 2 | <0.001 | 1.82 | 1.79 | 1.85 | 1.81 | 1.77 | 1.86 | 1.82 | 1.79 | 1.85 | 1.82 | 1.79 | 1.85 | 0.763 |
| | Per SD | Model 3 | <0.001 | 1.77 | 1.74 | 1.80 | 1.77 | 1.73 | 1.81 | 1.77 | 1.74 | 1.80 | 1.77 | 1.73 | 1.80 | 0.930 |
| Coronary athero. (I25) | Per SD | Model 1 | <0.001 | 1.47 | 1.45 | 1.49 | 1.55 | 1.52 | 1.58 | 1.47 | 1.45 | 1.49 | 1.42 | 1.39 | 1.44 | <0.001 |

| | | | | | | | | | | | | | | | | |
|---|---|---|---|---|---|---|---|---|---|---|---|---|---|---|---|---|
| | Per SD | Model 2 | <0.001 | 1.42 | 1.40 | 1.44 | 1.50 | 1.47 | 1.53 | 1.42 | 1.40 | 1.44 | 1.37 | 1.35 | 1.39 | <0.001 |
| | Per SD | Model 3 | <0.001 | 1.37 | 1.35 | 1.39 | 1.45 | 1.42 | 1.48 | 1.37 | 1.35 | 1.39 | 1.32 | 1.29 | 1.34 | <0.001 |
| Heart failure (I50) | Per SD | Model 1 | <0.001 | 1.76 | 1.73 | 1.79 | 1.92 | 1.87 | 1.98 | 1.80 | 1.77 | 1.83 | 1.71 | 1.68 | 1.74 | <0.001 |
| | Per SD | Model 2 | <0.001 | 1.69 | 1.66 | 1.72 | 1.85 | 1.80 | 1.91 | 1.73 | 1.69 | 1.76 | 1.64 | 1.60 | 1.67 | <0.001 |
| | Per SD | Model 3 | <0.001 | 1.62 | 1.59 | 1.65 | 1.80 | 1.74 | 1.85 | 1.66 | 1.63 | 1.69 | 1.57 | 1.53 | 1.60 | <0.001 |
| Hypertension (I10) | Per SD | Model 1 | <0.001 | 1.42 | 1.40 | 1.43 | 1.48 | 1.46 | 1.51 | 1.42 | 1.41 | 1.44 | 1.38 | 1.36 | 1.39 | <0.001 |
| | Per SD | Model 2 | <0.001 | 1.38 | 1.36 | 1.39 | 1.44 | 1.42 | 1.46 | 1.38 | 1.37 | 1.40 | 1.34 | 1.32 | 1.36 | <0.001 |
| | Per SD | Model 3 | <0.001 | 1.29 | 1.27 | 1.30 | 1.36 | 1.34 | 1.38 | 1.30 | 1.28 | 1.31 | 1.25 | 1.23 | 1.27 | <0.001 |
| IHD, broad (I20-I25) | Per SD | Model 1 | <0.001 | 1.40 | 1.38 | 1.42 | 1.45 | 1.42 | 1.48 | 1.41 | 1.39 | 1.42 | 1.37 | 1.35 | 1.39 | <0.001 |
| | Per SD | Model 2 | <0.001 | 1.35 | 1.34 | 1.37 | 1.40 | 1.37 | 1.43 | 1.36 | 1.34 | 1.38 | 1.33 | 1.31 | 1.35 | <0.001 |
| | Per SD | Model 3 | <0.001 | 1.30 | 1.28 | 1.32 | 1.36 | 1.33 | 1.39 | 1.31 | 1.29 | 1.33 | 1.28 | 1.25 | 1.30 | <0.001 |
| Lipoprot. disorders (E78) | Per SD | Model 1 | <0.001 | 1.26 | 1.24 | 1.28 | 1.32 | 1.29 | 1.34 | 1.26 | 1.25 | 1.28 | 1.22 | 1.20 | 1.24 | <0.001 |
| | Per SD | Model 2 | <0.001 | 1.22 | 1.21 | 1.24 | 1.28 | 1.25 | 1.30 | 1.22 | 1.21 | 1.24 | 1.19 | 1.17 | 1.21 | <0.001 |
| | Per SD | Model 3 | <0.001 | 1.15 | 1.14 | 1.17 | 1.21 | 1.19 | 1.23 | 1.15 | 1.14 | 1.17 | 1.12 | 1.10 | 1.13 | <0.001 |
| Liver cirrhosis (K74) | Per SD | Model 1 | 0.004 | 2.04 | 1.98 | 2.11 | 2.16 | 2.06 | 2.26 | 2.06 | 2.00 | 2.13 | 1.99 | 1.92 | 2.07 | 0.005 |
| | Per SD | Model 2 | 0.005 | 1.96 | 1.88 | 2.04 | 2.09 | 1.97 | 2.22 | 1.98 | 1.91 | 2.06 | 1.91 | 1.82 | 2.00 | 0.010 |
| | Per SD | Model 3 | 0.002 | 1.90 | 1.82 | 1.98 | 2.04 | 1.92 | 2.18 | 1.92 | 1.84 | 2.01 | 1.84 | 1.75 | 1.93 | 0.005 |
| MI, strict (I21) | Per SD | Model 3 | 0.086 | 1.33 | 1.30 | 1.36 | 1.37 | 1.32 | 1.42 | 1.34 | 1.30 | 1.37 | 1.31 | 1.28 | 1.35 | 0.060 |
| Obesity (E66) | Per SD | Model 1 | 0.001 | 1.69 | 1.67 | 1.71 | 1.73 | 1.70 | 1.76 | 1.69 | 1.67 | 1.71 | 1.66 | 1.64 | 1.69 | <0.001 |
| | Per SD | Model 2 | 0.001 | 1.61 | 1.59 | 1.63 | 1.66 | 1.63 | 1.69 | 1.62 | 1.60 | 1.64 | 1.59 | 1.56 | 1.61 | <0.001 |
| | Per SD | Model 3 | <0.001 | 1.21 | 1.19 | 1.23 | 1.26 | 1.24 | 1.29 | 1.22 | 1.20 | 1.24 | 1.19 | 1.17 | 1.21 | <0.001 |
| Renal failure (N17-N19) | Per SD | Model 1 | <0.001 | 1.79 | 1.77 | 1.81 | 1.86 | 1.82 | 1.90 | 1.80 | 1.78 | 1.83 | 1.76 | 1.74 | 1.79 | <0.001 |
| | Per SD | Model 2 | <0.001 | 1.71 | 1.69 | 1.73 | 1.78 | 1.75 | 1.82 | 1.73 | 1.71 | 1.75 | 1.69 | 1.66 | 1.71 | <0.001 |
| | Per SD | Model 3 | <0.001 | 1.65 | 1.63 | 1.68 | 1.73 | 1.69 | 1.77 | 1.67 | 1.65 | 1.69 | 1.63 | 1.60 | 1.65 | <0.001 |
| Type 2 diabetes (E11) | Per SD | Model 1 | <0.001 | 1.95 | 1.93 | 1.96 | 2.01 | 1.99 | 2.04 | 1.94 | 1.92 | 1.96 | 1.89 | 1.87 | 1.91 | <0.001 |
| | Per SD | Model 2 | <0.001 | 1.91 | 1.89 | 1.93 | 1.98 | 1.96 | 2.01 | 1.91 | 1.89 | 1.93 | 1.85 | 1.83 | 1.88 | <0.001 |
| | Per SD | Model 3 | <0.001 | 1.79 | 1.76 | 1.81 | 1.88 | 1.85 | 1.91 | 1.78 | 1.76 | 1.80 | 1.71 | 1.68 | 1.73 | <0.001 |
| **Loneliness (binary)** | | | | | | | | | | | | | | | | |
| Coronary athero. (I25) | Lonely | Model 1 | 0.040 | 1.43 | 1.38 | 1.49 | 1.50 | 1.41 | 1.59 | 1.44 | 1.39 | 1.50 | 1.40 | 1.34 | 1.47 | 0.055 |
| | Lonely | Model 2 | 0.048 | 1.29 | 1.24 | 1.34 | 1.35 | 1.27 | 1.43 | 1.30 | 1.25 | 1.35 | 1.26 | 1.21 | 1.32 | 0.067 |
| | Lonely | Model 3 | 0.051 | 1.27 | 1.23 | 1.32 | 1.33 | 1.25 | 1.41 | 1.28 | 1.23 | 1.33 | 1.24 | 1.19 | 1.30 | 0.070 |
| Heart failure (I50) | Lonely | Model 1 | 0.004 | 1.56 | 1.48 | 1.65 | 1.78 | 1.59 | 1.99 | 1.62 | 1.53 | 1.72 | 1.51 | 1.43 | 1.61 | 0.010 |
| | Lonely | Model 2 | 0.005 | 1.34 | 1.27 | 1.41 | 1.52 | 1.36 | 1.70 | 1.39 | 1.30 | 1.48 | 1.30 | 1.22 | 1.38 | 0.012 |
| | Lonely | Model 3 | 0.006 | 1.30 | 1.23 | 1.38 | 1.48 | 1.32 | 1.66 | 1.35 | 1.27 | 1.44 | 1.27 | 1.19 | 1.34 | 0.013 |
| Lipoprot. disorders (E78) | Lonely | Model 1 | 0.014 | 1.31 | 1.26 | 1.35 | 1.38 | 1.31 | 1.45 | 1.31 | 1.27 | 1.36 | 1.26 | 1.21 | 1.32 | 0.005 |
| | Lonely | Model 2 | 0.017 | 1.20 | 1.16 | 1.24 | 1.26 | 1.20 | 1.33 | 1.20 | 1.16 | 1.25 | 1.16 | 1.11 | 1.21 | 0.006 |
| | Lonely | Model 3 | 0.018 | 1.18 | 1.14 | 1.22 | 1.24 | 1.18 | 1.31 | 1.19 | 1.15 | 1.23 | 1.14 | 1.10 | 1.19 | 0.006 |
| Obesity (E66) | Lonely | Model 1 | 0.001 | 1.55 | 1.50 | 1.61 | 1.68 | 1.59 | 1.78 | 1.57 | 1.52 | 1.63 | 1.49 | 1.43 | 1.56 | 0.001 |
| | Lonely | Model 2 | 0.001 | 1.35 | 1.30 | 1.40 | 1.46 | 1.37 | 1.55 | 1.36 | 1.31 | 1.42 | 1.30 | 1.24 | 1.35 | 0.001 |
| | Lonely | Model 3 | 0.012 | 1.21 | 1.17 | 1.26 | 1.29 | 1.22 | 1.37 | 1.23 | 1.18 | 1.27 | 1.18 | 1.13 | 1.23 | 0.012 |
| Type 2 diabetes (E11) | Lonely | Model 1 | <0.001 | 1.66 | 1.59 | 1.72 | 1.77 | 1.68 | 1.88 | 1.66 | 1.60 | 1.73 | 1.58 | 1.51 | 1.66 | 0.002 |
| | Lonely | Model 2 | <0.001 | 1.39 | 1.33 | 1.44 | 1.48 | 1.40 | 1.57 | 1.39 | 1.34 | 1.45 | 1.33 | 1.26 | 1.39 | 0.002 |
| | Lonely | Model 3 | 0.002 | 1.32 | 1.27 | 1.37 | 1.40 | 1.32 | 1.48 | 1.32 | 1.27 | 1.37 | 1.26 | 1.20 | 1.33 | 0.006 |

| | | | | | | | | | | | | | | | | |
|---|---|---|---|---|---|---|---|---|---|---|---|---|---|---|---|---|
| **Loneliness (ordinal)** | | | | | | | | | | | | | | | | |
| Cerebral athero. (I65-I67) | Somewhat lonely | Model 1 | <0.001 | 1.30 | 1.26 | 1.36 | 1.48 | 1.35 | 1.61 | 1.36 | 1.30 | 1.43 | 1.28 | 1.23 | 1.33 | 0.008 |
| | Lonely | | <0.001 | 1.73 | 1.62 | 1.85 | 1.86 | 1.61 | 2.16 | 1.77 | 1.64 | 1.92 | 1.71 | 1.60 | 1.83 | 0.008 |
| | Somewhat lonely | Model 2 | 0.001 | 1.20 | 1.16 | 1.25 | 1.36 | 1.24 | 1.49 | 1.25 | 1.20 | 1.31 | 1.18 | 1.13 | 1.23 | 0.011 |
| | Lonely | | 0.001 | 1.49 | 1.40 | 1.59 | 1.60 | 1.38 | 1.85 | 1.53 | 1.41 | 1.65 | 1.48 | 1.38 | 1.58 | 0.011 |
| | Somewhat lonely | Model 3 | 0.001 | 1.20 | 1.16 | 1.25 | 1.36 | 1.24 | 1.48 | 1.25 | 1.19 | 1.31 | 1.18 | 1.13 | 1.23 | 0.011 |
| | Lonely | | 0.001 | 1.48 | 1.39 | 1.58 | 1.59 | 1.37 | 1.84 | 1.52 | 1.40 | 1.64 | 1.46 | 1.37 | 1.57 | 0.011 |
| Heart failure (I50) | Somewhat lonely | Model 1 | <0.001 | 1.25 | 1.21 | 1.30 | 1.32 | 1.23 | 1.42 | 1.27 | 1.22 | 1.32 | 1.24 | 1.19 | 1.29 | 0.011 |
| | Lonely | | <0.001 | 1.67 | 1.58 | 1.76 | 1.93 | 1.72 | 2.16 | 1.74 | 1.64 | 1.85 | 1.61 | 1.51 | 1.71 | 0.011 |
| | Somewhat lonely | Model 2 | 0.001 | 1.14 | 1.10 | 1.18 | 1.20 | 1.11 | 1.29 | 1.16 | 1.11 | 1.20 | 1.13 | 1.09 | 1.17 | 0.014 |
| | Lonely | | 0.001 | 1.39 | 1.32 | 1.48 | 1.61 | 1.43 | 1.81 | 1.46 | 1.37 | 1.55 | 1.35 | 1.27 | 1.43 | 0.014 |
| | Somewhat lonely | Model 3 | 0.001 | 1.13 | 1.09 | 1.17 | 1.19 | 1.10 | 1.28 | 1.15 | 1.10 | 1.19 | 1.12 | 1.08 | 1.16 | 0.015 |
| | Lonely | | 0.001 | 1.36 | 1.28 | 1.44 | 1.56 | 1.39 | 1.76 | 1.42 | 1.33 | 1.51 | 1.31 | 1.23 | 1.40 | 0.015 |
| Lipoprot. disorders (E78) | Somewhat lonely | Model 1 | 0.007 | 1.14 | 1.12 | 1.16 | 1.16 | 1.13 | 1.20 | 1.14 | 1.12 | 1.17 | 1.13 | 1.10 | 1.16 | 0.006 |
| | Lonely | | 0.007 | 1.35 | 1.31 | 1.40 | 1.43 | 1.36 | 1.51 | 1.36 | 1.31 | 1.41 | 1.30 | 1.25 | 1.36 | 0.006 |
| | Somewhat lonely | Model 2 | 0.010 | 1.08 | 1.06 | 1.10 | 1.10 | 1.07 | 1.13 | 1.08 | 1.06 | 1.11 | 1.07 | 1.05 | 1.10 | 0.008 |
| | Lonely | | 0.010 | 1.23 | 1.19 | 1.27 | 1.30 | 1.24 | 1.37 | 1.23 | 1.19 | 1.28 | 1.19 | 1.14 | 1.24 | 0.008 |
| | Somewhat lonely | Model 3 | 0.011 | 1.07 | 1.05 | 1.10 | 1.09 | 1.06 | 1.13 | 1.08 | 1.05 | 1.10 | 1.06 | 1.04 | 1.09 | 0.009 |
| | Lonely | | 0.011 | 1.21 | 1.17 | 1.25 | 1.28 | 1.21 | 1.34 | 1.21 | 1.17 | 1.26 | 1.17 | 1.12 | 1.22 | 0.009 |
| Obesity (E66) | Somewhat lonely | Model 1 | <0.001 | 1.30 | 1.27 | 1.33 | 1.35 | 1.30 | 1.41 | 1.31 | 1.28 | 1.34 | 1.27 | 1.24 | 1.31 | <0.001 |
| | Lonely | | <0.001 | 1.67 | 1.61 | 1.74 | 1.84 | 1.73 | 1.95 | 1.70 | 1.64 | 1.77 | 1.60 | 1.53 | 1.67 | <0.001 |
| | Somewhat lonely | Model 2 | <0.001 | 1.18 | 1.16 | 1.21 | 1.23 | 1.19 | 1.28 | 1.19 | 1.17 | 1.22 | 1.16 | 1.13 | 1.20 | <0.001 |
| | Lonely | | <0.001 | 1.42 | 1.37 | 1.48 | 1.56 | 1.47 | 1.66 | 1.45 | 1.39 | 1.50 | 1.36 | 1.30 | 1.42 | <0.001 |
| | Somewhat lonely | Model 3 | 0.007 | 1.12 | 1.10 | 1.15 | 1.16 | 1.11 | 1.20 | 1.13 | 1.10 | 1.15 | 1.10 | 1.08 | 1.14 | 0.006 |
| | Lonely | | 0.007 | 1.26 | 1.21 | 1.31 | 1.36 | 1.28 | 1.44 | 1.28 | 1.23 | 1.33 | 1.22 | 1.17 | 1.27 | 0.006 |
| Type 2 diabetes (E11) | Somewhat lonely | Model 1 | <0.001 | 1.33 | 1.29 | 1.36 | 1.34 | 1.29 | 1.39 | 1.33 | 1.29 | 1.36 | 1.32 | 1.28 | 1.36 | 0.006 |
| | Lonely | | <0.001 | 1.80 | 1.73 | 1.87 | 1.93 | 1.82 | 2.05 | 1.81 | 1.74 | 1.88 | 1.72 | 1.63 | 1.80 | 0.006 |
| | Somewhat lonely | Model 2 | <0.001 | 1.18 | 1.15 | 1.21 | 1.18 | 1.14 | 1.23 | 1.18 | 1.15 | 1.21 | 1.17 | 1.14 | 1.21 | 0.007 |
| | Lonely | | <0.001 | 1.46 | 1.41 | 1.52 | 1.57 | 1.48 | 1.67 | 1.47 | 1.41 | 1.53 | 1.40 | 1.33 | 1.47 | 0.007 |
| | Somewhat lonely | Model 3 | 0.003 | 1.15 | 1.12 | 1.18 | 1.15 | 1.11 | 1.20 | 1.15 | 1.12 | 1.18 | 1.14 | 1.11 | 1.18 | 0.019 |
| | Lonely | | 0.003 | 1.38 | 1.32 | 1.43 | 1.47 | 1.38 | 1.56 | 1.38 | 1.33 | 1.44 | 1.32 | 1.26 | 1.39 | 0.019 |
| **Social isolation (binary)** | | | | | | | | | | | | | | | | |
| Cerebral athero. (I65-I67) | Isolated | Model 1 | 0.018 | 1.48 | 1.40 | 1.56 | 1.61 | 1.43 | 1.81 | 1.52 | 1.43 | 1.62 | 1.45 | 1.37 | 1.54 | 0.099 |
| | Isolated | Model 2 | 0.024 | 1.23 | 1.17 | 1.30 | 1.34 | 1.19 | 1.51 | 1.27 | 1.19 | 1.35 | 1.22 | 1.15 | 1.29 | 0.121 |
| | Isolated | Model 3 | 0.023 | 1.23 | 1.17 | 1.30 | 1.34 | 1.19 | 1.51 | 1.27 | 1.19 | 1.35 | 1.21 | 1.15 | 1.29 | 0.118 |
| Coronary athero. (I25) | Isolated | Model 1 | 0.019 | 1.24 | 1.20 | 1.28 | 1.29 | 1.22 | 1.36 | 1.25 | 1.20 | 1.29 | 1.21 | 1.17 | 1.26 | 0.061 |
| | Isolated | Model 2 | 0.030 | 1.10 | 1.06 | 1.13 | 1.13 | 1.08 | 1.19 | 1.10 | 1.06 | 1.14 | 1.07 | 1.03 | 1.12 | 0.085 |
| | Isolated | Model 3 | 0.027 | 1.09 | 1.06 | 1.13 | 1.13 | 1.08 | 1.19 | 1.10 | 1.06 | 1.14 | 1.07 | 1.03 | 1.12 | 0.080 |
| Heart failure (I50) | Isolated | Model 1 | <0.001 | 1.51 | 1.44 | 1.58 | 1.78 | 1.62 | 1.95 | 1.59 | 1.51 | 1.67 | 1.45 | 1.38 | 1.53 | <0.001 |
| | Isolated | Model 2 | <0.001 | 1.25 | 1.19 | 1.31 | 1.46 | 1.33 | 1.60 | 1.31 | 1.24 | 1.38 | 1.20 | 1.14 | 1.26 | <0.001 |
| | Isolated | Model 3 | <0.001 | 1.24 | 1.19 | 1.30 | 1.46 | 1.33 | 1.60 | 1.30 | 1.24 | 1.37 | 1.20 | 1.14 | 1.26 | <0.001 |
| Hypertension (I10) | Isolated | Model 1 | 0.001 | 1.18 | 1.15 | 1.21 | 1.23 | 1.18 | 1.28 | 1.18 | 1.15 | 1.21 | 1.15 | 1.11 | 1.19 | 0.007 |
| | Isolated | Model 2 | 0.003 | 1.06 | 1.04 | 1.09 | 1.11 | 1.06 | 1.15 | 1.07 | 1.04 | 1.10 | 1.04 | 1.01 | 1.07 | 0.012 |

| | | | | | | | | | | | | | | | | |
|---|---|---|---|---|---|---|---|---|---|---|---|---|---|---|---|---|
| | Isolated | Model 3 | 0.003 | 1.06 | 1.03 | 1.09 | 1.11 | 1.06 | 1.15 | 1.07 | 1.04 | 1.10 | 1.04 | 1.01 | 1.07 | 0.012 |
| Lipoprot. disorders (E78) | Isolated | Model 1 | 0.039 | 1.17 | 1.13 | 1.20 | 1.20 | 1.15 | 1.26 | 1.17 | 1.13 | 1.20 | 1.14 | 1.10 | 1.18 | 0.053 |
| | Isolated | Model 2 | 0.057 | 1.06 | 1.03 | 1.09 | 1.09 | 1.04 | 1.14 | 1.06 | 1.03 | 1.09 | 1.04 | 1.00 | 1.08 | 0.073 |
| | Isolated | Model 3 | 0.053 | 1.05 | 1.02 | 1.09 | 1.09 | 1.04 | 1.13 | 1.06 | 1.03 | 1.09 | 1.03 | 1.00 | 1.07 | 0.070 |
| MI, strict (I21) | Isolated | Model 1 | 0.092 | 1.27 | 1.20 | 1.35 | 1.35 | 1.24 | 1.48 | 1.29 | 1.22 | 1.36 | 1.24 | 1.16 | 1.32 | 0.103 |
| Obesity (E66) | Isolated | Model 1 | 0.034 | 1.29 | 1.25 | 1.33 | 1.35 | 1.28 | 1.43 | 1.30 | 1.25 | 1.34 | 1.26 | 1.21 | 1.31 | 0.034 |
| | Isolated | Model 2 | 0.050 | 1.10 | 1.06 | 1.14 | 1.15 | 1.09 | 1.21 | 1.11 | 1.07 | 1.14 | 1.08 | 1.03 | 1.12 | 0.048 |
| Type 2 diabetes (E11) | Isolated | Model 1 | 0.013 | 1.51 | 1.46 | 1.56 | 1.56 | 1.48 | 1.64 | 1.51 | 1.46 | 1.56 | 1.48 | 1.42 | 1.54 | 0.093 |
| | Isolated | Model 2 | 0.020 | 1.23 | 1.18 | 1.27 | 1.26 | 1.20 | 1.33 | 1.23 | 1.19 | 1.27 | 1.20 | 1.15 | 1.25 | 0.123 |
| | Isolated | Model 3 | 0.036 | 1.21 | 1.17 | 1.25 | 1.24 | 1.18 | 1.31 | 1.21 | 1.17 | 1.25 | 1.19 | 1.14 | 1.24 | 0.182 |
| **Social isolation (ordinal)** | | | | | | | | | | | | | | | | |
| Cerebral athero. (I65-I67) | Somewhat isolated | Model 1 | 0.005 | 1.23 | 1.18 | 1.27 | 1.43 | 1.31 | 1.56 | 1.29 | 1.23 | 1.35 | 1.20 | 1.15 | 1.25 | <0.001 |
| | Isolated | | 0.005 | 1.55 | 1.46 | 1.64 | 1.81 | 1.59 | 2.07 | 1.63 | 1.52 | 1.75 | 1.51 | 1.42 | 1.61 | <0.001 |
| | Very isolated | | 0.005 | 2.40 | 2.06 | 2.81 | 2.89 | 2.09 | 4.01 | 2.55 | 2.14 | 3.05 | 2.32 | 1.96 | 2.75 | <0.001 |
| | Somewhat isolated | Model 2 | 0.009 | 1.12 | 1.08 | 1.16 | 1.30 | 1.19 | 1.42 | 1.18 | 1.12 | 1.23 | 1.09 | 1.05 | 1.14 | 0.001 |
| | Isolated | | 0.009 | 1.27 | 1.19 | 1.35 | 1.47 | 1.29 | 1.68 | 1.33 | 1.24 | 1.43 | 1.24 | 1.16 | 1.32 | 0.001 |
| | Very isolated | | 0.009 | 1.77 | 1.51 | 2.07 | 2.11 | 1.52 | 2.92 | 1.87 | 1.56 | 2.24 | 1.71 | 1.44 | 2.03 | 0.001 |
| | Somewhat isolated | Model 3 | 0.009 | 1.12 | 1.08 | 1.16 | 1.30 | 1.19 | 1.41 | 1.18 | 1.12 | 1.23 | 1.09 | 1.05 | 1.14 | 0.001 |
| | Isolated | | 0.009 | 1.27 | 1.19 | 1.34 | 1.47 | 1.29 | 1.68 | 1.33 | 1.24 | 1.43 | 1.23 | 1.16 | 1.32 | 0.001 |
| | Very isolated | | 0.009 | 1.77 | 1.51 | 2.07 | 2.11 | 1.52 | 2.93 | 1.87 | 1.57 | 2.24 | 1.71 | 1.44 | 2.03 | 0.001 |
| Coronary athero. (I25) | Somewhat isolated | Model 1 | 0.052 | 1.12 | 1.10 | 1.15 | 1.15 | 1.11 | 1.19 | 1.13 | 1.10 | 1.15 | 1.11 | 1.08 | 1.14 | 0.128 |
| | Isolated | | 0.052 | 1.29 | 1.24 | 1.33 | 1.35 | 1.28 | 1.43 | 1.29 | 1.25 | 1.34 | 1.25 | 1.20 | 1.31 | 0.128 |
| | Very isolated | | 0.052 | 1.49 | 1.34 | 1.66 | 1.55 | 1.32 | 1.82 | 1.50 | 1.35 | 1.67 | 1.46 | 1.29 | 1.67 | 0.128 |
| | Somewhat isolated | Model 2 | 0.085 | 1.05 | 1.03 | 1.07 | 1.07 | 1.03 | 1.11 | 1.05 | 1.03 | 1.08 | 1.04 | 1.01 | 1.07 | 0.187 |
| | Isolated | | 0.085 | 1.12 | 1.08 | 1.16 | 1.17 | 1.10 | 1.23 | 1.12 | 1.08 | 1.16 | 1.09 | 1.04 | 1.14 | 0.187 |
| | Very isolated | | 0.085 | 1.20 | 1.08 | 1.33 | 1.23 | 1.05 | 1.45 | 1.20 | 1.08 | 1.34 | 1.18 | 1.03 | 1.34 | 0.187 |
| | Somewhat isolated | Model 3 | 0.079 | 1.05 | 1.02 | 1.07 | 1.07 | 1.03 | 1.10 | 1.05 | 1.03 | 1.07 | 1.04 | 1.01 | 1.06 | 0.181 |
| | Isolated | | 0.079 | 1.11 | 1.07 | 1.15 | 1.16 | 1.10 | 1.23 | 1.12 | 1.08 | 1.16 | 1.08 | 1.04 | 1.13 | 0.181 |
| | Very isolated | | 0.079 | 1.21 | 1.09 | 1.34 | 1.24 | 1.05 | 1.46 | 1.21 | 1.09 | 1.35 | 1.19 | 1.04 | 1.36 | 0.181 |
| Heart failure (I50) | Somewhat isolated | Model 1 | <0.001 | 1.29 | 1.24 | 1.33 | 1.34 | 1.25 | 1.44 | 1.30 | 1.25 | 1.35 | 1.27 | 1.23 | 1.32 | <0.001 |
| | Isolated | | <0.001 | 1.65 | 1.57 | 1.73 | 1.93 | 1.74 | 2.14 | 1.73 | 1.63 | 1.83 | 1.59 | 1.50 | 1.68 | <0.001 |
| | Very isolated | | <0.001 | 2.14 | 1.86 | 2.47 | 3.13 | 2.46 | 3.98 | 2.36 | 2.04 | 2.73 | 1.90 | 1.61 | 2.24 | <0.001 |
| | Somewhat isolated | Model 2 | <0.001 | 1.16 | 1.12 | 1.20 | 1.20 | 1.12 | 1.29 | 1.17 | 1.13 | 1.22 | 1.15 | 1.11 | 1.19 | <0.001 |
| | Isolated | | <0.001 | 1.33 | 1.26 | 1.40 | 1.54 | 1.39 | 1.71 | 1.39 | 1.31 | 1.47 | 1.28 | 1.21 | 1.36 | <0.001 |
| | Very isolated | | <0.001 | 1.55 | 1.34 | 1.78 | 2.23 | 1.75 | 2.84 | 1.69 | 1.46 | 1.96 | 1.38 | 1.17 | 1.62 | <0.001 |
| | Somewhat isolated | Model 3 | <0.001 | 1.16 | 1.12 | 1.19 | 1.20 | 1.11 | 1.29 | 1.17 | 1.12 | 1.21 | 1.15 | 1.11 | 1.19 | <0.001 |
| | Isolated | | <0.001 | 1.32 | 1.25 | 1.39 | 1.53 | 1.38 | 1.70 | 1.38 | 1.30 | 1.46 | 1.27 | 1.20 | 1.35 | <0.001 |
| | Very isolated | | <0.001 | 1.56 | 1.35 | 1.80 | 2.23 | 1.76 | 2.84 | 1.70 | 1.47 | 1.97 | 1.39 | 1.18 | 1.64 | <0.001 |
| Hypertension (I10) | Somewhat isolated | Model 1 | 0.001 | 1.11 | 1.10 | 1.13 | 1.12 | 1.09 | 1.15 | 1.12 | 1.10 | 1.13 | 1.11 | 1.09 | 1.13 | 0.020 |
| | Isolated | | 0.001 | 1.23 | 1.19 | 1.26 | 1.28 | 1.22 | 1.34 | 1.23 | 1.20 | 1.27 | 1.20 | 1.16 | 1.24 | 0.020 |
| | Very isolated | | 0.001 | 1.27 | 1.16 | 1.40 | 1.42 | 1.24 | 1.63 | 1.28 | 1.17 | 1.41 | 1.19 | 1.06 | 1.33 | 0.020 |
| | Somewhat isolated | Model 2 | 0.004 | 1.06 | 1.04 | 1.07 | 1.06 | 1.03 | 1.09 | 1.06 | 1.04 | 1.07 | 1.05 | 1.03 | 1.07 | 0.037 |
| | Isolated | | 0.004 | 1.09 | 1.06 | 1.12 | 1.14 | 1.09 | 1.19 | 1.10 | 1.07 | 1.13 | 1.07 | 1.04 | 1.11 | 0.037 |

| | | | | | | | | | | | | | | | | |
|---|---|---|---|---|---|---|---|---|---|---|---|---|---|---|---|---|
| | Very isolated | | 0.004 | 1.07 | 0.97 | 1.18 | 1.19 | 1.04 | 1.37 | 1.08 | 0.98 | 1.19 | 1.00 | 0.89 | 1.13 | 0.037 |
| | Somewhat isolated | Model 3 | 0.004 | 1.05 | 1.03 | 1.07 | 1.06 | 1.03 | 1.09 | 1.05 | 1.03 | 1.07 | 1.05 | 1.03 | 1.07 | 0.040 |
| | Isolated | | 0.004 | 1.09 | 1.06 | 1.12 | 1.13 | 1.08 | 1.18 | 1.09 | 1.06 | 1.13 | 1.07 | 1.03 | 1.10 | 0.040 |
| | Very isolated | | 0.004 | 1.08 | 0.98 | 1.19 | 1.20 | 1.04 | 1.37 | 1.09 | 0.99 | 1.20 | 1.01 | 0.90 | 1.14 | 0.040 |
| Lipoprot. disorders (E78) | Somewhat isolated | Model 1 | 0.009 | 1.08 | 1.06 | 1.10 | 1.10 | 1.07 | 1.13 | 1.08 | 1.06 | 1.10 | 1.06 | 1.04 | 1.08 | 0.021 |
| | Isolated | | 0.009 | 1.19 | 1.16 | 1.23 | 1.24 | 1.18 | 1.30 | 1.20 | 1.16 | 1.24 | 1.17 | 1.12 | 1.21 | 0.021 |
| | Very isolated | | 0.009 | 1.30 | 1.17 | 1.43 | 1.42 | 1.24 | 1.63 | 1.30 | 1.17 | 1.44 | 1.21 | 1.07 | 1.38 | 0.021 |
| | Somewhat isolated | Model 2 | 0.016 | 1.02 | 1.00 | 1.04 | 1.05 | 1.02 | 1.08 | 1.02 | 1.01 | 1.04 | 1.01 | 0.99 | 1.03 | 0.033 |
| | Isolated | | 0.016 | 1.07 | 1.03 | 1.10 | 1.10 | 1.05 | 1.16 | 1.07 | 1.03 | 1.10 | 1.04 | 1.00 | 1.08 | 0.033 |
| | Very isolated | | 0.016 | 1.09 | 0.98 | 1.20 | 1.19 | 1.03 | 1.36 | 1.09 | 0.98 | 1.20 | 1.02 | 0.90 | 1.16 | 0.033 |
| | Somewhat isolated | Model 3 | 0.016 | 1.02 | 1.00 | 1.04 | 1.04 | 1.01 | 1.07 | 1.02 | 1.00 | 1.04 | 1.00 | 0.98 | 1.03 | 0.035 |
| | Isolated | | 0.016 | 1.06 | 1.03 | 1.10 | 1.10 | 1.05 | 1.15 | 1.06 | 1.03 | 1.10 | 1.04 | 1.00 | 1.08 | 0.035 |
| | Very isolated | | 0.016 | 1.10 | 0.99 | 1.21 | 1.19 | 1.04 | 1.37 | 1.10 | 0.99 | 1.22 | 1.03 | 0.91 | 1.17 | 0.035 |
| Obesity (E66) | Somewhat isolated | Model 1 | 0.004 | 1.20 | 1.17 | 1.22 | 1.25 | 1.20 | 1.29 | 1.20 | 1.18 | 1.23 | 1.17 | 1.14 | 1.20 | <0.001 |
| | Isolated | | 0.004 | 1.37 | 1.32 | 1.42 | 1.44 | 1.36 | 1.53 | 1.38 | 1.33 | 1.43 | 1.34 | 1.28 | 1.39 | <0.001 |
| | Very isolated | | 0.004 | 1.68 | 1.51 | 1.87 | 2.04 | 1.74 | 2.39 | 1.72 | 1.54 | 1.91 | 1.50 | 1.32 | 1.72 | <0.001 |
| | Somewhat isolated | Model 2 | 0.008 | 1.09 | 1.07 | 1.12 | 1.14 | 1.10 | 1.18 | 1.10 | 1.08 | 1.13 | 1.07 | 1.05 | 1.10 | 0.002 |
| | Isolated | | 0.008 | 1.14 | 1.10 | 1.18 | 1.20 | 1.13 | 1.27 | 1.15 | 1.11 | 1.19 | 1.11 | 1.07 | 1.16 | 0.002 |
| | Very isolated | | 0.008 | 1.27 | 1.14 | 1.41 | 1.54 | 1.31 | 1.80 | 1.30 | 1.16 | 1.45 | 1.14 | 1.00 | 1.30 | 0.002 |
| | Somewhat isolated | Model 3 | 0.073 | 1.03 | 1.01 | 1.06 | 1.07 | 1.03 | 1.11 | 1.04 | 1.02 | 1.06 | 1.02 | 0.99 | 1.05 | 0.023 |
| | Isolated | | 0.073 | 1.04 | 1.00 | 1.07 | 1.07 | 1.01 | 1.14 | 1.04 | 1.01 | 1.08 | 1.02 | 0.98 | 1.06 | 0.023 |
| | Very isolated | | 0.073 | 1.14 | 1.02 | 1.27 | 1.33 | 1.13 | 1.56 | 1.16 | 1.04 | 1.29 | 1.04 | 0.91 | 1.19 | 0.023 |
| Type 2 diabetes (E11) | Somewhat isolated | Model 1 | 0.003 | 1.28 | 1.25 | 1.31 | 1.32 | 1.27 | 1.37 | 1.28 | 1.25 | 1.31 | 1.25 | 1.22 | 1.29 | 0.040 |
| | Isolated | | 0.003 | 1.64 | 1.58 | 1.70 | 1.72 | 1.63 | 1.82 | 1.65 | 1.59 | 1.71 | 1.59 | 1.52 | 1.67 | 0.040 |
| | Very isolated | | 0.003 | 2.16 | 1.95 | 2.40 | 2.29 | 1.97 | 2.67 | 2.17 | 1.95 | 2.41 | 2.08 | 1.82 | 2.37 | 0.040 |
| | Somewhat isolated | Model 2 | 0.007 | 1.15 | 1.13 | 1.18 | 1.19 | 1.15 | 1.24 | 1.16 | 1.13 | 1.19 | 1.13 | 1.10 | 1.17 | 0.065 |
| | Isolated | | 0.007 | 1.30 | 1.25 | 1.35 | 1.36 | 1.28 | 1.44 | 1.30 | 1.25 | 1.35 | 1.26 | 1.21 | 1.32 | 0.065 |
| | Very isolated | | 0.007 | 1.52 | 1.37 | 1.69 | 1.61 | 1.38 | 1.87 | 1.52 | 1.37 | 1.69 | 1.46 | 1.28 | 1.67 | 0.065 |
| | Somewhat isolated | Model 3 | 0.017 | 1.13 | 1.10 | 1.16 | 1.16 | 1.12 | 1.21 | 1.13 | 1.10 | 1.16 | 1.11 | 1.08 | 1.14 | 0.126 |
| | Isolated | | 0.017 | 1.26 | 1.22 | 1.31 | 1.32 | 1.24 | 1.39 | 1.27 | 1.22 | 1.32 | 1.23 | 1.18 | 1.29 | 0.126 |
| | Very isolated | | 0.017 | 1.50 | 1.35 | 1.67 | 1.56 | 1.34 | 1.82 | 1.51 | 1.36 | 1.67 | 1.47 | 1.29 | 1.68 | 0.126 |
| **Loneliness/social isolation (cross-classification)** | | | | | | | | | | | | | | | | |
| Coronary athero. (I25) | Lonely | Model 1 | 0.033 | 1.41 | 1.35 | 1.48 | 1.47 | 1.38 | 1.58 | 1.42 | 1.36 | 1.49 | 1.38 | 1.31 | 1.46 | 0.104 |
| | Isolated | | 0.033 | 1.21 | 1.16 | 1.25 | 1.25 | 1.18 | 1.32 | 1.21 | 1.17 | 1.26 | 1.18 | 1.13 | 1.24 | 0.104 |
| | Both | | 0.033 | 1.60 | 1.49 | 1.72 | 1.71 | 1.53 | 1.91 | 1.61 | 1.49 | 1.73 | 1.54 | 1.40 | 1.68 | 0.104 |
| | Lonely | Model 2 | 0.048 | 1.30 | 1.24 | 1.36 | 1.35 | 1.26 | 1.45 | 1.31 | 1.25 | 1.37 | 1.27 | 1.21 | 1.34 | 0.138 |
| | Isolated | | 0.048 | 1.08 | 1.04 | 1.12 | 1.11 | 1.05 | 1.18 | 1.08 | 1.04 | 1.12 | 1.06 | 1.01 | 1.11 | 0.138 |
| | Both | | 0.048 | 1.32 | 1.22 | 1.42 | 1.40 | 1.26 | 1.57 | 1.32 | 1.23 | 1.43 | 1.27 | 1.16 | 1.39 | 0.138 |
| | Lonely | Model 3 | 0.046 | 1.28 | 1.22 | 1.34 | 1.33 | 1.24 | 1.42 | 1.29 | 1.23 | 1.34 | 1.25 | 1.19 | 1.32 | 0.137 |
| | Isolated | | 0.046 | 1.08 | 1.04 | 1.12 | 1.11 | 1.05 | 1.18 | 1.08 | 1.04 | 1.12 | 1.06 | 1.01 | 1.11 | 0.137 |
| | Both | | 0.046 | 1.30 | 1.21 | 1.40 | 1.39 | 1.24 | 1.55 | 1.31 | 1.21 | 1.41 | 1.25 | 1.14 | 1.37 | 0.137 |
| Heart failure (I50) | Lonely | Model 1 | <0.001 | 1.49 | 1.40 | 1.59 | 1.72 | 1.50 | 1.96 | 1.55 | 1.45 | 1.67 | 1.44 | 1.34 | 1.55 | <0.001 |
| | Isolated | | <0.001 | 1.46 | 1.39 | 1.54 | 1.74 | 1.57 | 1.93 | 1.54 | 1.45 | 1.63 | 1.40 | 1.32 | 1.48 | <0.001 |

| | | | | | | | | | | | | | | | | |
|---|---|---|---|---|---|---|---|---|---|---|---|---|---|---|---|---|
| | Both | | <0.001 | 2.04 | 1.85 | 2.25 | 2.41 | 1.99 | 2.93 | 2.14 | 1.92 | 2.39 | 1.96 | 1.76 | 2.18 | <0.001 |
| | Lonely | Model 2 | <0.001 | 1.32 | 1.23 | 1.40 | 1.51 | 1.33 | 1.73 | 1.37 | 1.28 | 1.48 | 1.27 | 1.19 | 1.37 | <0.001 |
| | Isolated | | <0.001 | 1.22 | 1.16 | 1.29 | 1.45 | 1.31 | 1.61 | 1.29 | 1.22 | 1.36 | 1.18 | 1.11 | 1.24 | <0.001 |
| | Both | | <0.001 | 1.53 | 1.38 | 1.69 | 1.80 | 1.48 | 2.18 | 1.60 | 1.43 | 1.78 | 1.47 | 1.31 | 1.64 | <0.001 |
| | Lonely | Model 3 | <0.001 | 1.28 | 1.20 | 1.37 | 1.47 | 1.29 | 1.68 | 1.34 | 1.24 | 1.44 | 1.24 | 1.16 | 1.33 | <0.001 |
| | Isolated | | <0.001 | 1.22 | 1.16 | 1.29 | 1.45 | 1.31 | 1.60 | 1.28 | 1.21 | 1.36 | 1.17 | 1.11 | 1.24 | <0.001 |
| | Both | | <0.001 | 1.49 | 1.35 | 1.65 | 1.76 | 1.45 | 2.14 | 1.57 | 1.40 | 1.75 | 1.43 | 1.28 | 1.60 | <0.001 |
| Hypertension (I10) | Lonely | Model 1 | 0.015 | 1.31 | 1.26 | 1.35 | 1.30 | 1.23 | 1.38 | 1.31 | 1.26 | 1.35 | 1.31 | 1.26 | 1.37 | 0.059 |
| | Isolated | | 0.015 | 1.15 | 1.12 | 1.19 | 1.20 | 1.15 | 1.26 | 1.16 | 1.13 | 1.19 | 1.13 | 1.09 | 1.17 | 0.059 |
| | Both | | 0.015 | 1.43 | 1.35 | 1.53 | 1.52 | 1.38 | 1.67 | 1.44 | 1.36 | 1.54 | 1.39 | 1.29 | 1.50 | 0.059 |
| | Lonely | Model 2 | 0.026 | 1.21 | 1.17 | 1.26 | 1.20 | 1.14 | 1.27 | 1.21 | 1.17 | 1.26 | 1.22 | 1.17 | 1.27 | 0.087 |
| | Isolated | | 0.026 | 1.05 | 1.02 | 1.08 | 1.09 | 1.05 | 1.14 | 1.06 | 1.03 | 1.09 | 1.03 | 1.00 | 1.07 | 0.087 |
| | Both | | 0.026 | 1.22 | 1.14 | 1.30 | 1.29 | 1.17 | 1.42 | 1.23 | 1.15 | 1.30 | 1.18 | 1.09 | 1.27 | 0.087 |
| | Lonely | Model 3 | 0.026 | 1.19 | 1.15 | 1.23 | 1.18 | 1.12 | 1.25 | 1.19 | 1.15 | 1.23 | 1.20 | 1.15 | 1.25 | 0.085 |
| | Isolated | | 0.026 | 1.05 | 1.02 | 1.08 | 1.09 | 1.04 | 1.14 | 1.06 | 1.03 | 1.09 | 1.03 | 1.00 | 1.07 | 0.085 |
| | Both | | 0.026 | 1.20 | 1.13 | 1.28 | 1.27 | 1.16 | 1.40 | 1.21 | 1.14 | 1.29 | 1.17 | 1.08 | 1.26 | 0.085 |
| Lipoprot. disorders (E78) | Lonely | Model 1 | 0.027 | 1.30 | 1.25 | 1.35 | 1.35 | 1.28 | 1.43 | 1.30 | 1.25 | 1.35 | 1.27 | 1.21 | 1.33 | 0.011 |
| | Isolated | | 0.027 | 1.15 | 1.11 | 1.18 | 1.17 | 1.12 | 1.23 | 1.15 | 1.11 | 1.19 | 1.13 | 1.09 | 1.18 | 0.011 |
| | Both | | 0.027 | 1.39 | 1.30 | 1.49 | 1.53 | 1.39 | 1.68 | 1.40 | 1.31 | 1.50 | 1.31 | 1.20 | 1.42 | 0.011 |
| | Lonely | Model 2 | 0.039 | 1.21 | 1.16 | 1.26 | 1.26 | 1.19 | 1.33 | 1.21 | 1.17 | 1.26 | 1.18 | 1.13 | 1.24 | 0.016 |
| | Isolated | | 0.039 | 1.05 | 1.01 | 1.08 | 1.07 | 1.02 | 1.12 | 1.05 | 1.02 | 1.08 | 1.04 | 1.00 | 1.08 | 0.016 |
| | Both | | 0.039 | 1.20 | 1.12 | 1.28 | 1.31 | 1.19 | 1.44 | 1.20 | 1.12 | 1.28 | 1.12 | 1.03 | 1.22 | 0.016 |
| | Lonely | Model 3 | 0.039 | 1.19 | 1.14 | 1.24 | 1.24 | 1.17 | 1.31 | 1.19 | 1.15 | 1.24 | 1.16 | 1.11 | 1.22 | 0.016 |
| | Isolated | | 0.039 | 1.05 | 1.01 | 1.08 | 1.07 | 1.02 | 1.12 | 1.05 | 1.01 | 1.08 | 1.03 | 0.99 | 1.08 | 0.016 |
| | Both | | 0.039 | 1.18 | 1.10 | 1.26 | 1.29 | 1.17 | 1.42 | 1.18 | 1.10 | 1.27 | 1.11 | 1.01 | 1.20 | 0.016 |
| Obesity (E66) | Lonely | Model 1 | 0.002 | 1.53 | 1.47 | 1.59 | 1.67 | 1.56 | 1.79 | 1.55 | 1.49 | 1.62 | 1.47 | 1.40 | 1.54 | 0.002 |
| | Isolated | | 0.002 | 1.24 | 1.20 | 1.29 | 1.31 | 1.23 | 1.39 | 1.25 | 1.21 | 1.30 | 1.22 | 1.17 | 1.27 | 0.002 |
| | Both | | 0.002 | 1.76 | 1.64 | 1.89 | 1.90 | 1.69 | 2.12 | 1.78 | 1.66 | 1.91 | 1.70 | 1.57 | 1.85 | 0.002 |
| | Lonely | Model 2 | 0.002 | 1.35 | 1.30 | 1.41 | 1.48 | 1.38 | 1.58 | 1.37 | 1.32 | 1.43 | 1.30 | 1.24 | 1.37 | 0.003 |
| | Isolated | | 0.002 | 1.08 | 1.04 | 1.12 | 1.13 | 1.06 | 1.20 | 1.09 | 1.05 | 1.13 | 1.06 | 1.01 | 1.10 | 0.003 |
| | Both | | 0.002 | 1.37 | 1.27 | 1.47 | 1.47 | 1.31 | 1.65 | 1.38 | 1.29 | 1.49 | 1.32 | 1.22 | 1.44 | 0.003 |
| | Lonely | Model 3 | 0.025 | 1.22 | 1.17 | 1.27 | 1.31 | 1.22 | 1.40 | 1.24 | 1.18 | 1.29 | 1.18 | 1.13 | 1.24 | 0.038 |
| | Isolated | | 0.025 | 1.01 | 0.98 | 1.05 | 1.05 | 0.99 | 1.12 | 1.02 | 0.98 | 1.06 | 1.00 | 0.95 | 1.04 | 0.038 |
| | Both | | 0.025 | 1.20 | 1.12 | 1.29 | 1.26 | 1.13 | 1.42 | 1.21 | 1.12 | 1.30 | 1.17 | 1.07 | 1.27 | 0.038 |
| Type 2 diabetes (E11) | Lonely | Model 1 | 0.002 | 1.59 | 1.52 | 1.67 | 1.71 | 1.60 | 1.83 | 1.60 | 1.53 | 1.67 | 1.52 | 1.44 | 1.61 | 0.011 |
| | Isolated | | 0.002 | 1.45 | 1.40 | 1.51 | 1.49 | 1.41 | 1.58 | 1.45 | 1.40 | 1.51 | 1.42 | 1.36 | 1.49 | 0.011 |
| | Both | | 0.002 | 2.13 | 1.98 | 2.29 | 2.29 | 2.06 | 2.53 | 2.14 | 1.99 | 2.29 | 2.03 | 1.86 | 2.22 | 0.011 |
| | Lonely | Model 2 | 0.002 | 1.37 | 1.31 | 1.44 | 1.47 | 1.38 | 1.58 | 1.38 | 1.32 | 1.44 | 1.31 | 1.24 | 1.39 | 0.013 |
| | Isolated | | 0.002 | 1.20 | 1.15 | 1.24 | 1.23 | 1.16 | 1.30 | 1.20 | 1.16 | 1.25 | 1.18 | 1.13 | 1.24 | 0.013 |
| | Both | | 0.002 | 1.55 | 1.45 | 1.67 | 1.66 | 1.50 | 1.85 | 1.56 | 1.45 | 1.67 | 1.48 | 1.35 | 1.62 | 0.013 |
| | Lonely | Model 3 | 0.007 | 1.30 | 1.24 | 1.36 | 1.38 | 1.29 | 1.48 | 1.30 | 1.24 | 1.36 | 1.24 | 1.18 | 1.32 | 0.035 |
| | Isolated | | 0.007 | 1.18 | 1.14 | 1.23 | 1.21 | 1.14 | 1.28 | 1.19 | 1.14 | 1.23 | 1.17 | 1.11 | 1.22 | 0.035 |
| | Both | | 0.007 | 1.48 | 1.38 | 1.59 | 1.58 | 1.42 | 1.75 | 1.49 | 1.38 | 1.60 | 1.42 | 1.30 | 1.55 | 0.035 |

*Note:* Shown for exposure-outcome-model combinations with exposure-specific Schoenfeld $p < 0.1$ (Table S22). Hazard ratios and 95% confidence intervals at 2, 5 and 10 years of follow-up were derived from Cox models including an interaction between the exposure and log-transformed follow-up time (follow-up split into one-year intervals; log time centred at the mean log time of events). Proportional hazards model = hazard ratio from the primary model (Tables S15-S21). Time interaction $p$ = joint Wald test of the exposure × log time terms. *P*-values are not corrected for multiple testing. Hazard ratios for MileAge delta and the MMPS are per one SD increase; those for loneliness and isolation are relative to being not lonely, not isolated, or neither, respectively. For liver cirrhosis, Models 2 and 3 for the MMPS were refitted with simplified covariate coding (see Table S22), so their proportional hazards model estimates differ slightly from Table S16. athero. = atherosclerosis; CI = confidence interval; CKD = chronic kidney disease; HR = hazard ratio; IHD = ischaemic heart disease; lipoprot. = lipoprotein; MI = myocardial infarction; MMPS = Metabolomic Mortality Profile Score; SD = standard deviation. Time since the baseline assessment (in days) was used as the underlying time axis. Model 1–adjusted for chronological age and sex; Model 2–adjusted for chronological age, sex, ethnicity, highest educational/professional qualification, annual gross household income and Townsend deprivation index; Model 3–adjusted for chronological age, sex, ethnicity, highest educational/professional qualification, annual gross household income, Townsend deprivation index and body fat percentage.

### GWAS quality control and SNP heritability

**Table S24.** GWAS quality control and SNP heritability

| | | Variants | | | | | LDSC | | |
|---|---|---|---|---|---|---|---|---|---|
| Trait | $N$ | Tested | GWS [a] | Loci [b] | $\lambda_{GC}$ | $\lambda_{1000}$ | Intercept (SE) | Ratio (SE) | $h^2_{SNP}$ (SE) |
| Loneliness | 243,672 | 7,180,606 | 182 | 3 | 1.1655 | 1.0007 | 1.021 (0.007) | 0.094 (0.033) | 0.042 (0.002) |
| Social isolation | 244,617 | 7,180,667 | 137 | 3 | 1.1492 | 1.0006 | 1.018 (0.007) | 0.087 (0.036) | 0.039 (0.003) |
| MileAge delta | 211,595 | 7,180,760 | 19457 | 351 | 1.2587 | 1.0012 | 1.060 (0.013) | 0.122 (0.026) | 0.102 (0.006) |
| MMPS | 211,235 | 7,180,779 | 10359 | 277 | 1.3437 | 1.0016 | 1.082 (0.014) | 0.140 (0.024) | 0.121 (0.006) |

*Note:* GWS = genome-wide significance; LDSC = linkage disequilibrium score regression; SE = standard error; SNP = single nucleotide polymorphism. [a] Number of genome-wide significant variants prior to LD clumping ($p < 5 \times 10^{-8}$). [b] Independent loci after LD clumping ($r^2 \leq 0.1$, 500 kb window) using the 1000 Genomes Project Phase 3 European reference panel. Counts may be slight underestimates for MileAge delta and the MMPS due to a small number of top variants absent from the LD reference panel (982 and 241 variants respectively). $\lambda_{GC}$, genomic inflation factor computed from all post-QC variants. $\lambda_{1000}$, $\lambda_{GC}$ scaled to $N = 1000$. LDSC intercept and ratio estimated by LD score regression. $h^2_{SNP}$ heritability on the observed scale estimated by LD score regression.

### MR effects of loneliness and isolation on metabolomic ageing

**Table S25.** Path a: effect of loneliness and isolation on metabolomic ageing (IVW-MR)

| Exposure | Metabolomic | $\beta$ | 95% CI | | $p$ | nSNP |
| --- | --- | --- | --- | --- | --- | --- |
| Loneliness | MileAge delta | -0.11 | -0.75 | 0.54 | 0.740 | 33 |
| Social isolation | | -0.38 | -1.63 | 0.87 | 0.740 | 39 |
| Loneliness | MMPS | 0.18 | -0.00 | 0.36 | 0.113 | 33 |
| Social isolation | | 0.11 | -0.08 | 0.31 | 0.264 | 39 |

*Note:* CI = confidence interval; IVW-MR = inverse variance weighted Mendelian randomisation; nSNP = number of genetic instruments. *P*-values are Benjamini-Hochberg-adjusted. Shaded cells indicate $p < 0.05$.

### MR effects of metabolomic ageing on cardiometabolic outcomes

**Table S26.** Path b: effect of metabolomic ageing on cardiometabolic outcomes (IVW-MR)

| | MileAge delta | | | | | MMPS | | | | |
|---|---|---|---|---|---|---|---|---|---|---|
| Outcome | Log-odds | 95% CI | | $p$ | nSNP | Log-odds | 95% CI | | $p$ | nSNP |
| Angina | 0.05 | 0.02 | 0.07 | <0.001 | 119 | 0.15 | -0.01 | 0.32 | 0.102 | 106 |
| Cerebral athero. | -0.00 | -0.06 | 0.05 | 0.972 | 117 | -0.03 | -0.31 | 0.26 | 0.862 | 106 |
| Cirrhosis | 0.03 | -0.03 | 0.08 | 0.348 | 118 | -0.09 | -0.30 | 0.11 | 0.380 | 106 |
| CKD | 0.01 | -0.01 | 0.03 | 0.241 | 119 | 0.14 | 0.03 | 0.24 | 0.027 | 106 |
| Coronary athero. | 0.05 | 0.02 | 0.08 | <0.001 | 119 | 0.15 | -0.04 | 0.34 | 0.130 | 106 |
| Heart failure | 0.03 | 0.02 | 0.05 | <0.001 | 118 | 0.20 | 0.10 | 0.29 | <0.001 | 106 |
| Hyperchol. | 0.06 | 0.02 | 0.09 | 0.001 | 118 | -0.36 | -0.57 | -0.16 | 0.004 | 106 |
| Hypertension | 0.02 | 0.00 | 0.04 | 0.021 | 119 | 0.16 | 0.05 | 0.28 | 0.019 | 106 |
| IHD (broad) | 0.05 | 0.02 | 0.07 | <0.001 | 119 | 0.15 | -0.01 | 0.30 | 0.102 | 106 |
| Lipoprot. disord. | 0.10 | 0.06 | 0.14 | <0.001 | 118 | -0.28 | -0.57 | 0.02 | 0.102 | 106 |
| MI (strict) | 0.05 | 0.02 | 0.08 | <0.001 | 119 | 0.16 | -0.02 | 0.33 | 0.110 | 106 |
| Obesity | 0.02 | -0.01 | 0.04 | 0.257 | 117 | 0.16 | 0.01 | 0.32 | 0.073 | 106 |
| Renal failure | 0.01 | -0.01 | 0.02 | 0.348 | 119 | 0.12 | 0.03 | 0.20 | 0.028 | 106 |
| Type 2 diabetes | 0.03 | 0.01 | 0.06 | 0.021 | 119 | 0.24 | 0.10 | 0.38 | 0.005 | 106 |
| Unstable angina | 0.04 | 0.01 | 0.07 | 0.009 | 118 | 0.19 | 0.01 | 0.36 | 0.074 | 106 |

*Note:* athero. = atherosclerosis; CI = confidence interval; CKD = chronic kidney disease; IHD = ischaemic heart disease; IVW-MR = inverse variance weighted Mendelian randomisation; lipoprot. = lipoprotein; MI = myocardial infarction; nSNP = number of genetic instruments. *P*-values are Benjamini-Hochberg-adjusted. Shaded cells indicate $p < 0.05$.

### MR effects of loneliness and isolation on cardiometabolic outcomes

**Table S27.** Path c: total effect of loneliness and isolation on cardiometabolic outcomes (IVW-MR)

| | Loneliness | | | | | Social isolation | | | | |
|---|---|---|---|---|---|---|---|---|---|---|
| Outcome | Log-odds | 95% CI | | $p$ | nSNP | Log-odds | 95% CI | | $p$ | nSNP |
| Angina | 0.37 | 0.04 | 0.69 | 0.101 | 33 | 0.26 | -0.02 | 0.54 | 0.203 | 38 |
| Cerebral athero. | -0.83 | -2.29 | 0.63 | 0.330 | 33 | 0.20 | -0.98 | 1.39 | 0.900 | 38 |
| Cirrhosis | -0.06 | -0.56 | 0.43 | 0.808 | 33 | 0.13 | -0.34 | 0.60 | 0.882 | 38 |
| CKD | 0.07 | -0.26 | 0.40 | 0.723 | 33 | 0.02 | -0.24 | 0.27 | 0.948 | 38 |
| Coronary athero. | 0.36 | 0.02 | 0.70 | 0.101 | 33 | 0.23 | 0.00 | 0.45 | 0.173 | 38 |
| Heart failure | 0.35 | -0.04 | 0.75 | 0.174 | 33 | 0.04 | -0.16 | 0.25 | 0.900 | 38 |
| Hyperchol. | 0.23 | -0.08 | 0.55 | 0.241 | 33 | -0.00 | -0.17 | 0.16 | 0.965 | 38 |
| Hypertension | 0.19 | -0.19 | 0.57 | 0.369 | 33 | 0.20 | 0.04 | 0.37 | 0.173 | 38 |
| IHD (broad) | 0.33 | 0.02 | 0.64 | 0.101 | 33 | 0.15 | -0.07 | 0.37 | 0.364 | 38 |
| Lipoprot. disord. | 0.18 | -0.14 | 0.50 | 0.330 | 33 | 0.03 | -0.17 | 0.23 | 0.900 | 38 |
| MI (strict) | 0.50 | 0.13 | 0.87 | 0.057 | 33 | 0.26 | -0.03 | 0.56 | 0.203 | 38 |
| Obesity | 0.31 | -0.13 | 0.75 | 0.250 | 33 | 0.24 | 0.02 | 0.46 | 0.173 | 38 |
| Renal failure | 0.28 | -0.06 | 0.62 | 0.205 | 33 | 0.14 | -0.11 | 0.39 | 0.532 | 38 |
| Type 2 diabetes | 0.43 | 0.02 | 0.84 | 0.101 | 33 | 0.23 | 0.01 | 0.46 | 0.173 | 38 |
| Unstable angina | 0.70 | 0.31 | 1.09 | 0.007 | 33 | 0.11 | -0.19 | 0.41 | 0.805 | 38 |

*Note:* athero. = atherosclerosis; CI = confidence interval; CKD = chronic kidney disease; IHD = ischaemic heart disease; IVW-MR = inverse variance weighted Mendelian randomisation; lipoprot. = lipoprotein; MI = myocardial infarction; nSNP = number of genetic instruments. *P*-values are Benjamini-Hochberg-adjusted. Shaded cells indicate $p < 0.05$.

#### Two-step MR for mediation

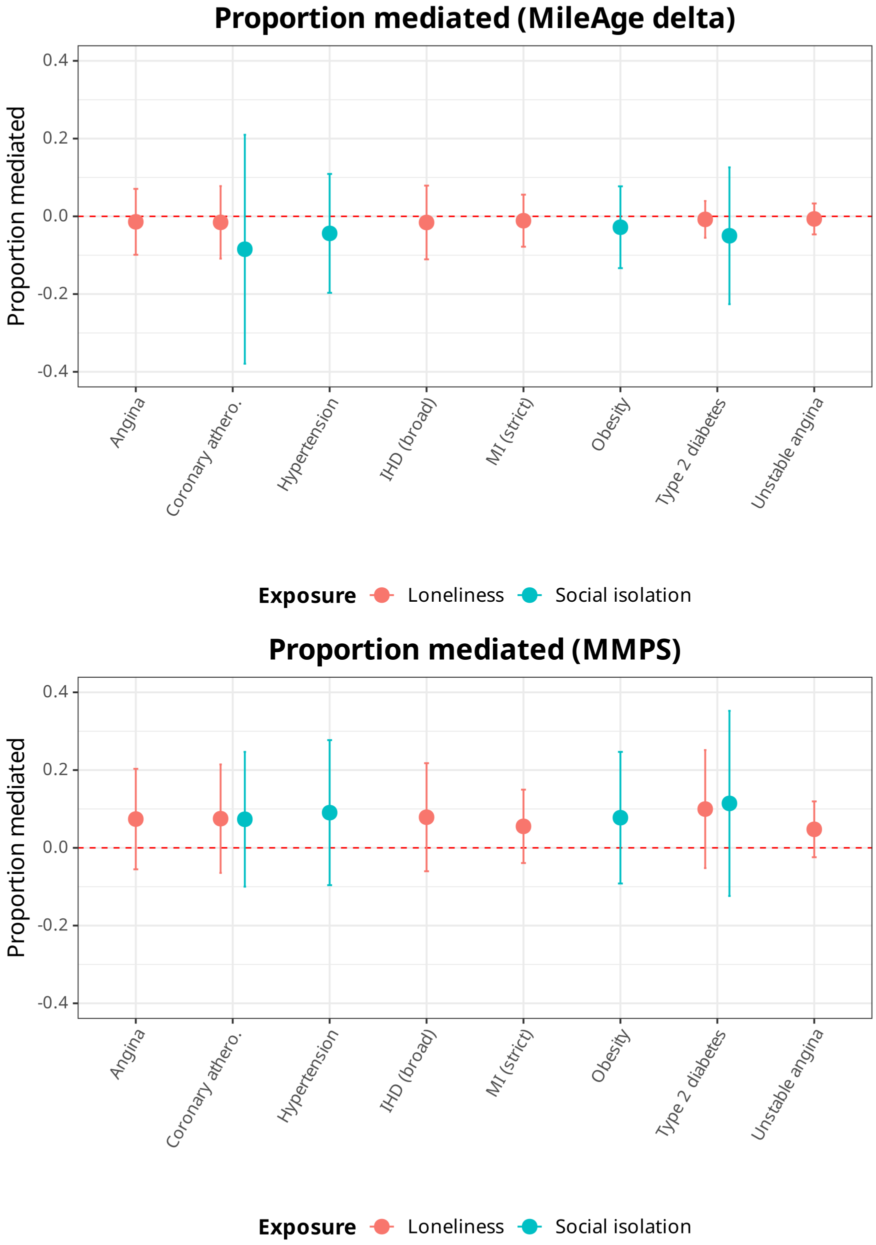



**Figure S17.** Proportion of the effects of loneliness and isolation on cardiometabolic outcomes mediated via MileAge delta (top) and the MMPS (bottom). Points show the estimated proportion mediated and error bars represent 95% confidence intervals. Only outcomes where path c (total effect of loneliness or isolation → outcome) was at least nominally significant (unadjusted $p < 0.05$) in the IVW-MR analysis are shown. Negative proportions indicate an indirect effect in the opposite direction to the total effect.

**Table S28.** Proportion of loneliness and isolation effects on cardiometabolic outcomes mediated via metabolomic ageing (IVW-MR)

| | Path a (exposure → mediator) | | | | Path b (mediator → outcome) | | | | Path c (total effect) | | | | Proportion mediated | | |
|---|---|---|---|---|---|---|---|---|---|---|---|---|---|---|---|
| Outcome | $\beta$ | 95% CI | | $p$ | Log-odds | 95% CI | | $p$ | Log-odds | 95% CI | | $p$ | Prop. | 95% CI | |
| **Loneliness via MileAge delta** | | | | | | | | | | | | | | | |
| Angina | -0.11 | -0.75 | 0.54 | 0.740 | 0.05 | 0.02 | 0.07 | <0.001 | 0.37 | 0.04 | 0.69 | 0.101 | -0.01 | -0.10 | 0.07 |
| Coronary athero. | -0.11 | -0.75 | 0.54 | 0.740 | 0.05 | 0.02 | 0.08 | <0.001 | 0.36 | 0.02 | 0.70 | 0.101 | -0.02 | -0.11 | 0.08 |
| IHD (broad) | -0.11 | -0.75 | 0.54 | 0.740 | 0.05 | 0.02 | 0.07 | <0.001 | 0.33 | 0.02 | 0.64 | 0.101 | -0.02 | -0.11 | 0.08 |
| MI (strict) | -0.11 | -0.75 | 0.54 | 0.740 | 0.05 | 0.02 | 0.08 | <0.001 | 0.50 | 0.13 | 0.87 | 0.057 | -0.01 | -0.08 | 0.06 |
| Type 2 diabetes | -0.11 | -0.75 | 0.54 | 0.740 | 0.03 | 0.01 | 0.06 | 0.021 | 0.43 | 0.02 | 0.84 | 0.101 | -0.01 | -0.06 | 0.04 |
| Unstable angina | -0.11 | -0.75 | 0.54 | 0.740 | 0.04 | 0.01 | 0.07 | 0.009 | 0.70 | 0.31 | 1.09 | 0.007 | -0.01 | -0.05 | 0.03 |
| **Loneliness via MMPS** | | | | | | | | | | | | | | | |
| Angina | 0.18 | -0.00 | 0.36 | 0.113 | 0.15 | -0.01 | 0.32 | 0.102 | 0.37 | 0.04 | 0.69 | 0.101 | 0.07 | -0.06 | 0.20 |
| Coronary athero. | 0.18 | -0.00 | 0.36 | 0.113 | 0.15 | -0.04 | 0.34 | 0.130 | 0.36 | 0.02 | 0.70 | 0.101 | 0.08 | -0.06 | 0.21 |
| IHD (broad) | 0.18 | -0.00 | 0.36 | 0.113 | 0.15 | -0.01 | 0.30 | 0.102 | 0.33 | 0.02 | 0.64 | 0.101 | 0.08 | -0.06 | 0.22 |
| MI (strict) | 0.18 | -0.00 | 0.36 | 0.113 | 0.16 | -0.02 | 0.33 | 0.110 | 0.50 | 0.13 | 0.87 | 0.057 | 0.06 | -0.04 | 0.15 |
| Type 2 diabetes | 0.18 | -0.00 | 0.36 | 0.113 | 0.24 | 0.10 | 0.38 | 0.005 | 0.43 | 0.02 | 0.84 | 0.101 | 0.10 | -0.05 | 0.25 |
| Unstable angina | 0.18 | -0.00 | 0.36 | 0.113 | 0.19 | 0.01 | 0.36 | 0.074 | 0.70 | 0.31 | 1.09 | 0.007 | 0.05 | -0.02 | 0.12 |
| **Social isolation via MileAge delta** | | | | | | | | | | | | | | | |
| Coronary athero. | -0.38 | -1.63 | 0.87 | 0.740 | 0.05 | 0.02 | 0.08 | <0.001 | 0.23 | 0.00 | 0.45 | 0.173 | -0.08 | -0.38 | 0.21 |
| Hypertension | -0.38 | -1.63 | 0.87 | 0.740 | 0.02 | 0.00 | 0.04 | 0.021 | 0.20 | 0.04 | 0.37 | 0.173 | -0.04 | -0.20 | 0.11 |
| Obesity | -0.38 | -1.63 | 0.87 | 0.740 | 0.02 | -0.01 | 0.04 | 0.257 | 0.24 | 0.02 | 0.46 | 0.173 | -0.03 | -0.13 | 0.08 |
| Type 2 diabetes | -0.38 | -1.63 | 0.87 | 0.740 | 0.03 | 0.01 | 0.06 | 0.021 | 0.23 | 0.01 | 0.46 | 0.173 | -0.05 | -0.23 | 0.13 |
| **Social isolation via MMPS** | | | | | | | | | | | | | | | |
| Coronary athero. | 0.11 | -0.08 | 0.31 | 0.264 | 0.15 | -0.04 | 0.34 | 0.130 | 0.23 | 0.00 | 0.45 | 0.173 | 0.07 | -0.10 | 0.25 |
| Hypertension | 0.11 | -0.08 | 0.31 | 0.264 | 0.16 | 0.05 | 0.28 | 0.019 | 0.20 | 0.04 | 0.37 | 0.173 | 0.09 | -0.10 | 0.28 |
| Obesity | 0.11 | -0.08 | 0.31 | 0.264 | 0.16 | 0.01 | 0.32 | 0.073 | 0.24 | 0.02 | 0.46 | 0.173 | 0.08 | -0.09 | 0.25 |
| Type 2 diabetes | 0.11 | -0.08 | 0.31 | 0.264 | 0.24 | 0.10 | 0.38 | 0.005 | 0.23 | 0.01 | 0.46 | 0.173 | 0.11 | -0.12 | 0.35 |

*Note:* athero. = atherosclerosis; CI = confidence interval; IHD = ischaemic heart disease; MI = myocardial infarction. Path a = effect of loneliness or isolation on metabolomic ageing; path b = effect of metabolomic ageing on cardiometabolic outcomes; path c = total effect of loneliness or isolation on the cardiometabolic outcomes. Proportion mediated = indirect effect / total effect (delta method), estimated for outcomes with at least nominally significant total effects (unadjusted $p < 0.05$). Negative proportions indicate an indirect effect in the opposite direction to the total effect; as the effects of loneliness and isolation on MileAge delta were close to zero, these reflect imprecision rather than suppression. *P*-values are Benjamini-Hochberg-adjusted. Shaded cells indicate $p < 0.05$.

### Genetic instrument QC

**Table S29.** Genetic instrument quality control for loneliness and isolation → metabolomic ageing

| Exposure | Outcome | nSNP | Mean F | Min F | Max F |
| --- | --- | --- | --- | --- | --- |
| Loneliness | MileAge delta | 33 | 24.84 | 20.91 | 49.56 |
| Social isolation | | 39 | 24.07 | 20.87 | 41.91 |
| Loneliness | MMPS | 33 | 24.84 | 20.91 | 49.56 |
| Social isolation | | 39 | 24.07 | 20.87 | 41.91 |

*Note:* nSNP = number of independent genetic instruments after linkage disequilibrium clumping and weak instrument exclusion ($F$-statistic $\geq 10$). $F$-statistics computed as $\beta^2/\mathrm{SE}^2$ per instrument.

### MR sensitivity loneliness and isolation metabolomic ageing

**Table S30.** Path a: effect of loneliness and isolation on metabolomic ageing, all MR methods

| Exposure | Outcome | Method | nSNP | $\beta$ | 95% CI | | $p$ |
|---|---|---|---|---|---|---|---|
| Loneliness | MileAge delta | IVW-MR | 33 | -0.11 | -0.75 | 0.54 | 0.740 |
| | | MR-Median | 33 | -0.53 | -1.26 | 0.19 | 0.149 |
| | | MR-Mode | 33 | -0.79 | -2.24 | 0.65 | 0.288 |
| | | MR-Egger | 33 | -0.53 | -2.96 | 1.89 | 0.670 |
| Social isolation | MileAge delta | IVW-MR | 39 | -0.38 | -1.63 | 0.87 | 0.740 |
| | | MR-Median | 39 | 0.01 | -0.54 | 0.56 | 0.958 |
| | | MR-Mode | 39 | -0.07 | -1.33 | 1.19 | 0.917 |
| | | MR-Egger | 39 | -0.32 | -4.59 | 3.95 | 0.885 |
| Loneliness | MMPS | IVW-MR | 33 | 0.18 | -0.00 | 0.36 | 0.113 |
| | | MR-Median | 33 | 0.13 | -0.04 | 0.30 | 0.137 |
| | | MR-Mode | 33 | 0.16 | -0.24 | 0.56 | 0.435 |
| | | MR-Egger | 33 | -0.17 | -0.85 | 0.51 | 0.635 |
| Social isolation | MMPS | IVW-MR | 39 | 0.11 | -0.08 | 0.31 | 0.264 |
| | | MR-Median | 39 | 0.11 | -0.03 | 0.25 | 0.112 |
| | | MR-Mode | 39 | 0.03 | -0.22 | 0.28 | 0.790 |
| | | MR-Egger | 39 | 0.33 | -0.34 | 0.99 | 0.341 |

*Note:* CI = confidence interval; IVW-MR = inverse variance weighted Mendelian randomisation; MR-Median = weighted median; MR-Mode = weighted mode; MR-Egger = MR-Egger regression. nSNP = number of genetic instruments. *P*-values for IVW-MR are Benjamini-Hochberg-adjusted; those for the other methods are unadjusted. Shaded cells indicate IVW-MR estimates with $p < 0.05$.

### MR sensitivity MileAge delta cardiometabolic outcomes

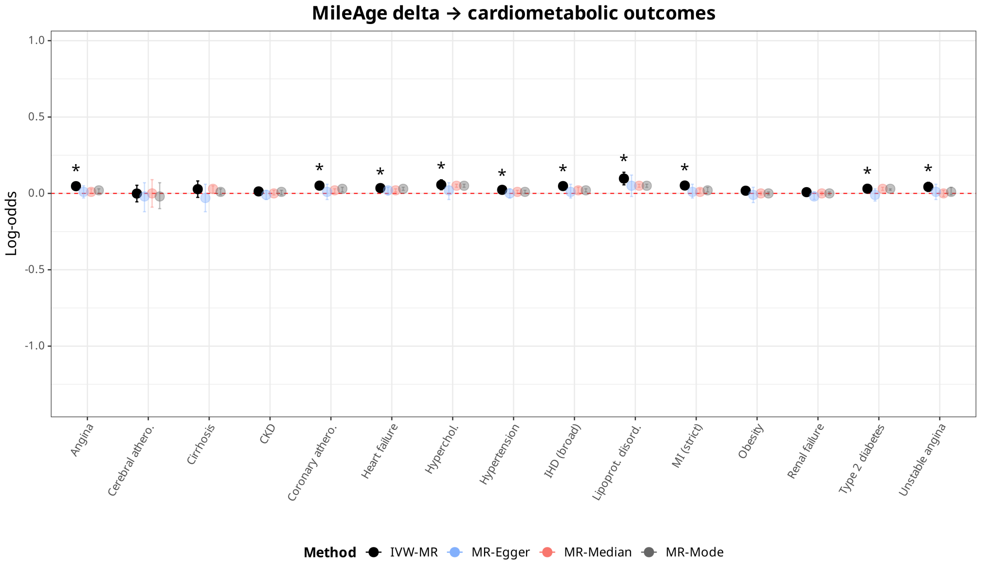


**Figure S18.** Effect of MileAge delta on cardiometabolic outcomes: all MR methods. Estimates shown are log-odds and 95% confidence intervals from Mendelian randomisation analyses of the effect of MileAge delta on cardiometabolic outcomes. Four MR methods are shown: inverse variance weighted (IVW-MR), MR-Egger, weighted median (MR-Median) and weighted mode (MR-Mode). athero. = atherosclerosis; CKD = chronic kidney disease; IHD = ischaemic heart disease; lipoprot. = lipoprotein; MI = myocardial infarction. Asterisks indicate statistically significant IVW-MR associations, after correcting $p$-values for multiple testing using the Benjamini-Hochberg procedure. Hash symbols indicate nominally significant IVW-MR associations (unadjusted $p < 0.05$).

**Table S31.** Path b: effect of MileAge delta on cardiometabolic outcomes, all MR methods

| Outcome | Method | nSNP | Log-odds | 95% CI | | $p$ |
|---|---|---|---|---|---|---|
| Angina | IVW-MR | 119 | 0.05 | 0.02 | 0.07 | <0.001 |
| | MR-Median | 119 | 0.01 | -0.00 | 0.03 | 0.144 |
| | MR-Mode | 119 | 0.02 | 0.00 | 0.03 | 0.039 |
| | MR-Egger | 119 | 0.01 | -0.03 | 0.05 | 0.628 |
| Cerebral athero. | IVW-MR | 117 | -0.00 | -0.06 | 0.05 | 0.972 |
| | MR-Median | 117 | 0.00 | -0.09 | 0.09 | 0.991 |
| | MR-Mode | 117 | -0.02 | -0.10 | 0.07 | 0.710 |
| | MR-Egger | 117 | -0.02 | -0.12 | 0.07 | 0.601 |
| Cirrhosis | IVW-MR | 118 | 0.03 | -0.03 | 0.08 | 0.348 |
| | MR-Median | 118 | 0.03 | 0.00 | 0.05 | 0.020 |
| | MR-Mode | 118 | 0.01 | -0.01 | 0.03 | 0.439 |
| | MR-Egger | 118 | -0.03 | -0.12 | 0.06 | 0.504 |
| CKD | IVW-MR | 119 | 0.01 | -0.01 | 0.03 | 0.241 |
| | MR-Median | 119 | 0.00 | -0.01 | 0.02 | 0.845 |
| | MR-Mode | 119 | 0.01 | -0.01 | 0.02 | 0.458 |
| | MR-Egger | 119 | -0.01 | -0.04 | 0.02 | 0.423 |
| Coronary athero. | IVW-MR | 119 | 0.05 | 0.02 | 0.08 | <0.001 |
| | MR-Median | 119 | 0.02 | -0.00 | 0.03 | 0.078 |
| | MR-Mode | 119 | 0.03 | 0.01 | 0.04 | <0.001 |
| | MR-Egger | 119 | 0.01 | -0.04 | 0.06 | 0.673 |
| Heart failure | IVW-MR | 118 | 0.03 | 0.02 | 0.05 | <0.001 |
| | MR-Median | 118 | 0.02 | 0.01 | 0.03 | 0.005 |
| | MR-Mode | 118 | 0.03 | 0.02 | 0.04 | <0.001 |
| | MR-Egger | 118 | 0.02 | -0.01 | 0.04 | 0.191 |
| Hyperchol. | IVW-MR | 118 | 0.06 | 0.02 | 0.09 | 0.001 |
| | MR-Median | 118 | 0.05 | 0.04 | 0.06 | <0.001 |
| | MR-Mode | 118 | 0.05 | 0.04 | 0.06 | <0.001 |
| | MR-Egger | 118 | 0.02 | -0.04 | 0.07 | 0.531 |
| Hypertension | IVW-MR | 119 | 0.02 | 0.00 | 0.04 | 0.021 |
| | MR-Median | 119 | 0.01 | 0.00 | 0.02 | 0.032 |
| | MR-Mode | 119 | 0.01 | 0.00 | 0.02 | 0.017 |
| | MR-Egger | 119 | -0.00 | -0.03 | 0.03 | 0.779 |
| IHD (broad) | IVW-MR | 119 | 0.05 | 0.02 | 0.07 | <0.001 |
| | MR-Median | 119 | 0.02 | 0.00 | 0.04 | 0.011 |
| | MR-Mode | 119 | 0.02 | 0.01 | 0.03 | <0.001 |
| | MR-Egger | 119 | 0.01 | -0.03 | 0.06 | 0.523 |
| Lipoprot. disord. | IVW-MR | 118 | 0.10 | 0.06 | 0.14 | <0.001 |
| | MR-Median | 118 | 0.05 | 0.04 | 0.06 | <0.001 |
| | MR-Mode | 118 | 0.05 | 0.04 | 0.06 | <0.001 |
| | MR-Egger | 118 | 0.05 | -0.02 | 0.12 | 0.191 |
| MI (strict) | IVW-MR | 119 | 0.05 | 0.02 | 0.08 | <0.001 |
| | MR-Median | 119 | 0.01 | -0.00 | 0.03 | 0.110 |
| | MR-Mode | 119 | 0.02 | 0.01 | 0.04 | 0.006 |
| | MR-Egger | 119 | 0.01 | -0.03 | 0.06 | 0.638 |
| Obesity | IVW-MR | 117 | 0.02 | -0.01 | 0.04 | 0.257 |
| | MR-Median | 117 | 0.00 | -0.01 | 0.01 | 0.660 |
| | MR-Mode | 117 | 0.00 | -0.01 | 0.01 | 0.789 |
| | MR-Egger | 117 | -0.01 | -0.06 | 0.04 | 0.704 |
| Renal failure | IVW-MR | 119 | 0.01 | -0.01 | 0.02 | 0.348 |
| | MR-Median | 119 | -0.00 | -0.01 | 0.01 | 0.799 |
| | MR-Mode | 119 | 0.00 | -0.01 | 0.01 | 0.946 |
| | MR-Egger | 119 | -0.02 | -0.04 | 0.01 | 0.229 |
| Type 2 diabetes | IVW-MR | 119 | 0.03 | 0.01 | 0.06 | 0.021 |
| | MR-Median | 119 | 0.03 | 0.02 | 0.04 | <0.001 |
| | MR-Mode | 119 | 0.03 | 0.02 | 0.03 | <0.001 |
| | MR-Egger | 119 | -0.01 | -0.05 | 0.03 | 0.705 |
| Unstable angina | IVW-MR | 118 | 0.04 | 0.01 | 0.07 | 0.009 |

| | | | | | | |
|---|---|---|---|---|---|---|
| | MR-Median | 118 | -0.00 | -0.02 | 0.02 | 0.885 |
| | MR-Mode | 118 | 0.01 | -0.01 | 0.04 | 0.214 |
| | MR-Egger | 118 | 0.01 | -0.04 | 0.06 | 0.673 |

*Note:* athero. = atherosclerosis; CI = confidence interval; CKD = chronic kidney disease; hyperchol. = hypercholesterolaemia; IHD = ischaemic heart disease; lipoprot. disord. = lipoprotein disorders; MI = myocardial infarction. nSNP = number of genetic instruments. *P*-values for IVW-MR are Benjamini-Hochberg-adjusted; those for the other methods are unadjusted. Shaded cells indicate IVW-MR estimates with $p < 0.05$.

### MR sensitivity MMPS cardiometabolic outcomes

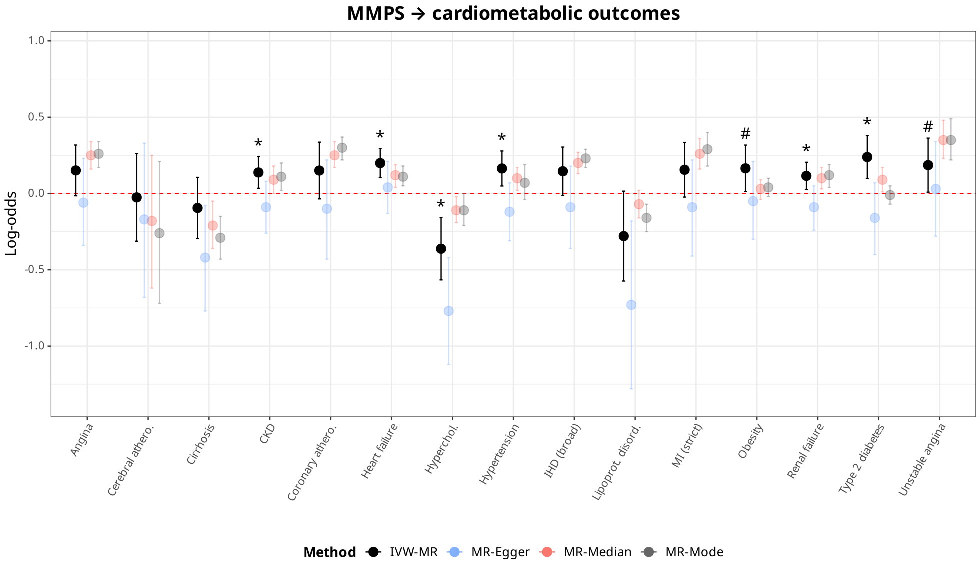


**Figure S19.** Effect of the MMPS on cardiometabolic outcomes: all MR methods. Estimates shown are log-odds and 95% confidence intervals from Mendelian randomisation analyses of the effect of the MMPS on cardiometabolic outcomes. Four MR methods are shown: inverse variance weighted (IVW-MR), MR-Egger, weighted median (MR-Median) and weighted mode (MR-Mode). athero. = atherosclerosis; CKD = chronic kidney disease; IHD = ischaemic heart disease; lipoprot. = lipoprotein; MI = myocardial infarction. Asterisks indicate statistically significant IVW-MR associations, after correcting $p$-values for multiple testing using the Benjamini-Hochberg procedure. Hash symbols indicate nominally significant IVW-MR associations (unadjusted $p < 0.05$).

**Table S32.** Path b: effect of the MMPS on cardiometabolic outcomes, all MR methods

| Outcome | Method | nSNP | Log-odds | 95% CI | | $p$ |
|---|---|---|---|---|---|---|
| Angina | IVW-MR | 106 | 0.15 | -0.01 | 0.32 | 0.102 |
| | MR-Median | 106 | 0.25 | 0.16 | 0.34 | <0.001 |
| | MR-Mode | 106 | 0.26 | 0.17 | 0.34 | <0.001 |
| | MR-Egger | 106 | -0.06 | -0.34 | 0.23 | 0.708 |
| Cerebral athero. | IVW-MR | 106 | -0.03 | -0.31 | 0.26 | 0.862 |
| | MR-Median | 106 | -0.18 | -0.62 | 0.25 | 0.409 |
| | MR-Mode | 106 | -0.26 | -0.72 | 0.21 | 0.285 |
| | MR-Egger | 106 | -0.17 | -0.68 | 0.33 | 0.509 |
| Cirrhosis | IVW-MR | 106 | -0.09 | -0.30 | 0.11 | 0.380 |
| | MR-Median | 106 | -0.21 | -0.36 | -0.05 | 0.008 |
| | MR-Mode | 106 | -0.29 | -0.43 | -0.15 | <0.001 |
| | MR-Egger | 106 | -0.42 | -0.77 | -0.08 | 0.017 |
| CKD | IVW-MR | 106 | 0.14 | 0.03 | 0.24 | 0.027 |
| | MR-Median | 106 | 0.09 | -0.00 | 0.18 | 0.051 |
| | MR-Mode | 106 | 0.11 | 0.02 | 0.20 | 0.017 |
| | MR-Egger | 106 | -0.09 | -0.26 | 0.08 | 0.308 |
| Coronary athero. | IVW-MR | 106 | 0.15 | -0.04 | 0.34 | 0.130 |
| | MR-Median | 106 | 0.25 | 0.17 | 0.34 | <0.001 |
| | MR-Mode | 106 | 0.30 | 0.22 | 0.37 | <0.001 |
| | MR-Egger | 106 | -0.10 | -0.43 | 0.22 | 0.541 |
| Heart failure | IVW-MR | 106 | 0.20 | 0.10 | 0.29 | <0.001 |
| | MR-Median | 106 | 0.12 | 0.04 | 0.19 | 0.002 |
| | MR-Mode | 106 | 0.11 | 0.05 | 0.18 | <0.001 |
| | MR-Egger | 106 | 0.04 | -0.13 | 0.21 | 0.627 |
| Hyperchol. | IVW-MR | 106 | -0.36 | -0.57 | -0.16 | 0.004 |
| | MR-Median | 106 | -0.11 | -0.19 | -0.02 | 0.012 |
| | MR-Mode | 106 | -0.11 | -0.21 | -0.00 | 0.045 |
| | MR-Egger | 106 | -0.77 | -1.12 | -0.42 | <0.001 |
| Hypertension | IVW-MR | 106 | 0.16 | 0.05 | 0.28 | 0.019 |
| | MR-Median | 106 | 0.10 | 0.02 | 0.17 | 0.010 |
| | MR-Mode | 106 | 0.07 | -0.04 | 0.19 | 0.196 |
| | MR-Egger | 106 | -0.12 | -0.31 | 0.07 | 0.209 |
| IHD (broad) | IVW-MR | 106 | 0.15 | -0.01 | 0.30 | 0.102 |
| | MR-Median | 106 | 0.20 | 0.13 | 0.27 | <0.001 |
| | MR-Mode | 106 | 0.23 | 0.17 | 0.29 | <0.001 |
| | MR-Egger | 106 | -0.09 | -0.36 | 0.18 | 0.498 |
| Lipoprot. disord. | IVW-MR | 106 | -0.28 | -0.57 | 0.02 | 0.102 |
| | MR-Median | 106 | -0.07 | -0.16 | 0.02 | 0.151 |
| | MR-Mode | 106 | -0.16 | -0.25 | -0.07 | <0.001 |
| | MR-Egger | 106 | -0.73 | -1.28 | -0.18 | 0.011 |
| MI (strict) | IVW-MR | 106 | 0.16 | -0.02 | 0.33 | 0.110 |
| | MR-Median | 106 | 0.26 | 0.16 | 0.36 | <0.001 |
| | MR-Mode | 106 | 0.29 | 0.18 | 0.40 | <0.001 |
| | MR-Egger | 106 | -0.09 | -0.41 | 0.22 | 0.554 |
| Obesity | IVW-MR | 106 | 0.16 | 0.01 | 0.32 | 0.073 |
| | MR-Median | 106 | 0.03 | -0.04 | 0.09 | 0.431 |
| | MR-Mode | 106 | 0.04 | -0.02 | 0.10 | 0.156 |
| | MR-Egger | 106 | -0.05 | -0.30 | 0.21 | 0.729 |
| Renal failure | IVW-MR | 106 | 0.12 | 0.03 | 0.20 | 0.028 |
| | MR-Median | 106 | 0.10 | 0.03 | 0.17 | 0.008 |
| | MR-Mode | 106 | 0.12 | 0.04 | 0.19 | 0.003 |
| | MR-Egger | 106 | -0.09 | -0.24 | 0.05 | 0.218 |
| Type 2 diabetes | IVW-MR | 106 | 0.24 | 0.10 | 0.38 | 0.005 |
| | MR-Median | 106 | 0.09 | 0.01 | 0.17 | 0.022 |
| | MR-Mode | 106 | -0.01 | -0.07 | 0.05 | 0.822 |
| | MR-Egger | 106 | -0.16 | -0.40 | 0.07 | 0.181 |
| Unstable angina | IVW-MR | 106 | 0.19 | 0.01 | 0.36 | 0.074 |
| | MR-Median | 106 | 0.35 | 0.23 | 0.48 | <0.001 |

| | | | | | | |
|---|---|---|---|---|---|---|
| | MR-Mode | 106 | 0.35 | 0.22 | 0.49 | <0.001 |
| | MR-Egger | 106 | 0.03 | -0.28 | 0.34 | 0.842 |

*Note:* athero. = atherosclerosis; CI = confidence interval; CKD = chronic kidney disease; hyperchol. = hypercholesterolaemia; IHD = ischaemic heart disease; lipoprot. disord. = lipoprotein disorders; MI = myocardial infarction. nSNP = number of genetic instruments. *P*-values for IVW-MR are Benjamini-Hochberg-adjusted; those for the other methods are unadjusted. Shaded cells indicate IVW-MR estimates with $p < 0.05$.

### MR sensitivity loneliness cardiometabolic outcomes

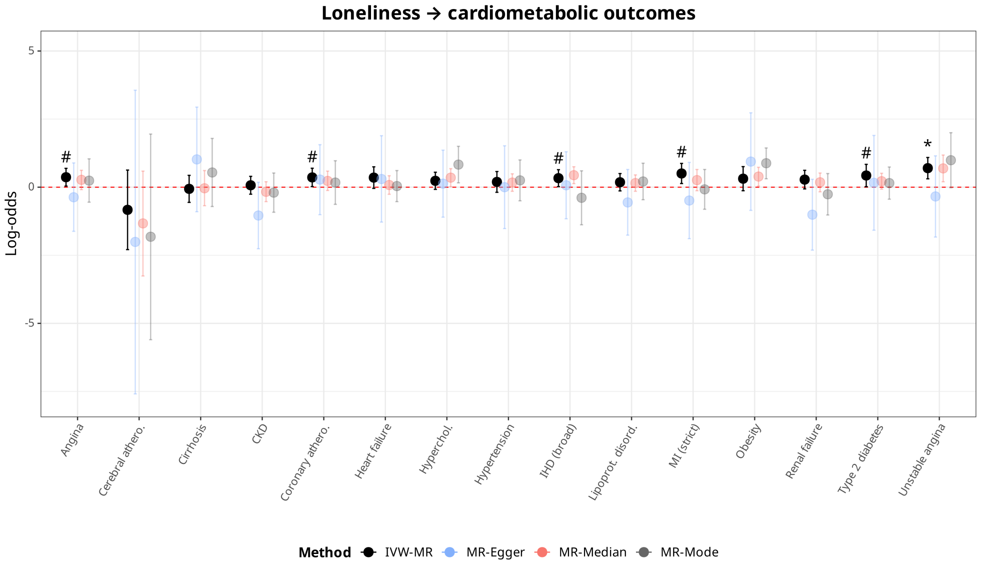


**Figure S20.** Total effect of loneliness on cardiometabolic outcomes: all MR methods. Estimates shown are log-odds and 95% confidence intervals from Mendelian randomisation analyses of the total effect of loneliness on cardiometabolic outcomes. Four MR methods are shown: inverse variance weighted (IVW-MR), MR-Egger, weighted median (MR-Median) and weighted mode (MR-Mode). athero. = atherosclerosis; CKD = chronic kidney disease; IHD = ischaemic heart disease; lipoprot. = lipoprotein; MI = myocardial infarction. Asterisks indicate statistically significant IVW-MR associations, after correcting $p$-values for multiple testing using the Benjamini-Hochberg procedure. Hash symbols indicate nominally significant IVW-MR associations (unadjusted $p < 0.05$).

**Table S33.** Path c: total effect of loneliness on cardiometabolic outcomes, all MR methods

| Outcome | Method | nSNP | Log-odds | 95% CI | | $p$ |
|---|---|---|---|---|---|---|
| Angina | IVW-MR | 33 | 0.37 | 0.04 | 0.69 | 0.101 |
| | MR-Median | 33 | 0.27 | -0.09 | 0.62 | 0.138 |
| | MR-Mode | 33 | 0.24 | -0.55 | 1.04 | 0.553 |
| | MR-Egger | 33 | -0.37 | -1.62 | 0.89 | 0.571 |
| Cerebral athero. | IVW-MR | 33 | -0.83 | -2.29 | 0.63 | 0.330 |
| | MR-Median | 33 | -1.33 | -3.26 | 0.59 | 0.175 |
| | MR-Mode | 33 | -1.82 | -5.60 | 1.95 | 0.350 |
| | MR-Egger | 33 | -2.01 | -7.59 | 3.56 | 0.484 |
| Cirrhosis | IVW-MR | 33 | -0.06 | -0.56 | 0.43 | 0.808 |
| | MR-Median | 33 | -0.04 | -0.68 | 0.61 | 0.915 |
| | MR-Mode | 33 | 0.54 | -0.71 | 1.79 | 0.403 |
| | MR-Egger | 33 | 1.02 | -0.90 | 2.94 | 0.306 |
| CKD | IVW-MR | 33 | 0.07 | -0.26 | 0.40 | 0.723 |
| | MR-Median | 33 | -0.17 | -0.53 | 0.20 | 0.369 |
| | MR-Mode | 33 | -0.20 | -0.92 | 0.52 | 0.586 |
| | MR-Egger | 33 | -1.04 | -2.26 | 0.18 | 0.106 |
| Coronary athero. | IVW-MR | 33 | 0.36 | 0.02 | 0.70 | 0.101 |
| | MR-Median | 33 | 0.23 | -0.12 | 0.59 | 0.199 |
| | MR-Mode | 33 | 0.17 | -0.63 | 0.97 | 0.685 |
| | MR-Egger | 33 | 0.28 | -1.01 | 1.56 | 0.677 |
| Heart failure | IVW-MR | 33 | 0.35 | -0.04 | 0.75 | 0.174 |
| | MR-Median | 33 | 0.08 | -0.26 | 0.42 | 0.648 |
| | MR-Mode | 33 | 0.04 | -0.53 | 0.61 | 0.892 |
| | MR-Egger | 33 | 0.30 | -1.28 | 1.89 | 0.709 |
| Hyperchol. | IVW-MR | 33 | 0.23 | -0.08 | 0.55 | 0.241 |
| | MR-Median | 33 | 0.35 | 0.02 | 0.68 | 0.037 |
| | MR-Mode | 33 | 0.83 | 0.16 | 1.50 | 0.022 |
| | MR-Egger | 33 | 0.13 | -1.10 | 1.36 | 0.838 |
| Hypertension | IVW-MR | 33 | 0.19 | -0.19 | 0.57 | 0.369 |
| | MR-Median | 33 | 0.17 | -0.15 | 0.49 | 0.291 |
| | MR-Mode | 33 | 0.25 | -0.50 | 1.00 | 0.511 |
| | MR-Egger | 33 | -0.00 | -1.52 | 1.52 | 0.998 |
| IHD (broad) | IVW-MR | 33 | 0.33 | 0.02 | 0.64 | 0.101 |
| | MR-Median | 33 | 0.44 | 0.13 | 0.75 | 0.005 |
| | MR-Mode | 33 | -0.39 | -1.38 | 0.60 | 0.448 |
| | MR-Egger | 33 | 0.07 | -1.16 | 1.30 | 0.914 |
| Lipoprot. disord. | IVW-MR | 33 | 0.18 | -0.14 | 0.50 | 0.330 |
| | MR-Median | 33 | 0.15 | -0.15 | 0.45 | 0.315 |
| | MR-Mode | 33 | 0.21 | -0.46 | 0.88 | 0.542 |
| | MR-Egger | 33 | -0.56 | -1.76 | 0.65 | 0.374 |
| MI (strict) | IVW-MR | 33 | 0.50 | 0.13 | 0.87 | 0.057 |
| | MR-Median | 33 | 0.26 | -0.13 | 0.65 | 0.185 |
| | MR-Mode | 33 | -0.08 | -0.81 | 0.65 | 0.830 |
| | MR-Egger | 33 | -0.49 | -1.89 | 0.91 | 0.501 |
| Obesity | IVW-MR | 33 | 0.31 | -0.13 | 0.75 | 0.250 |
| | MR-Median | 33 | 0.39 | 0.04 | 0.73 | 0.027 |
| | MR-Mode | 33 | 0.88 | 0.31 | 1.44 | 0.005 |
| | MR-Egger | 33 | 0.94 | -0.85 | 2.73 | 0.313 |
| Renal failure | IVW-MR | 33 | 0.28 | -0.06 | 0.62 | 0.205 |
| | MR-Median | 33 | 0.18 | -0.17 | 0.52 | 0.316 |
| | MR-Mode | 33 | -0.26 | -1.02 | 0.50 | 0.511 |
| | MR-Egger | 33 | -1.01 | -2.31 | 0.29 | 0.138 |
| Type 2 diabetes | IVW-MR | 33 | 0.43 | 0.02 | 0.84 | 0.101 |
| | MR-Median | 33 | 0.22 | -0.07 | 0.51 | 0.129 |
| | MR-Mode | 33 | 0.15 | -0.44 | 0.74 | 0.617 |
| | MR-Egger | 33 | 0.16 | -1.58 | 1.90 | 0.859 |
| Unstable angina | IVW-MR | 33 | 0.70 | 0.31 | 1.09 | 0.007 |

| | | | | | | |
|---|---|---|---|---|---|---|
| | MR-Median | 33 | 0.69 | 0.20 | 1.18 | 0.006 |
| | MR-Mode | 33 | 0.99 | -0.02 | 2.00 | 0.063 |
| | MR-Egger | 33 | -0.34 | -1.83 | 1.15 | 0.661 |

*Note:* athero. = atherosclerosis; CI = confidence interval; CKD = chronic kidney disease; hyperchol. = hypercholesterolaemia; IHD = ischaemic heart disease; lipoprot. disord. = lipoprotein disorders; MI = myocardial infarction. nSNP = number of genetic instruments. *P*-values for IVW-MR are Benjamini-Hochberg-adjusted; those for the other methods are unadjusted. Shaded cells indicate IVW-MR estimates with $p < 0.05$.

### MR sensitivity social isolation cardiometabolic outcomes

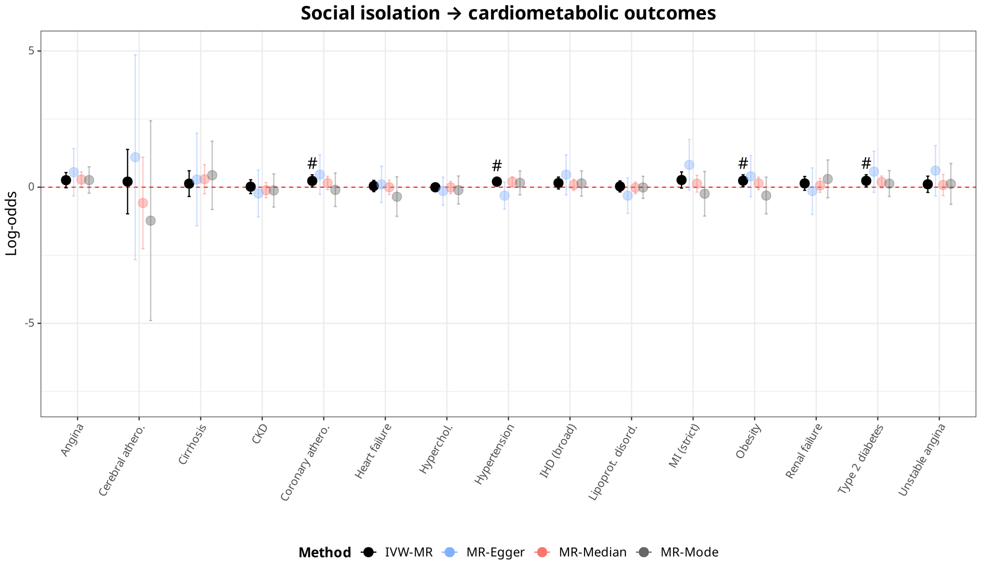


**Figure S21.** Total effect of social isolation on cardiometabolic outcomes: all MR methods. Estimates shown are log-odds and 95% confidence intervals from Mendelian randomisation analyses of the total effect of social isolation on cardiometabolic outcomes. Four MR methods are shown: inverse variance weighted (IVW-MR), MR-Egger, weighted median (MR-Median) and weighted mode (MR-Mode). athero. = atherosclerosis; CKD = chronic kidney disease; IHD = ischaemic heart disease; lipoprot. = lipoprotein; MI = myocardial infarction. Asterisks indicate statistically significant IVW-MR associations, after correcting *p*-values for multiple testing using the Benjamini-Hochberg procedure. Hash symbols indicate nominally significant IVW-MR associations (unadjusted $p < 0.05$).

**Table S34.** Path c: total effect of social isolation on cardiometabolic outcomes, all MR methods

| Outcome | Method | nSNP | Log-odds | 95% CI | | $p$ |
|---|---|---|---|---|---|---|
| Angina | IVW-MR | 38 | 0.26 | -0.02 | 0.54 | 0.203 |
| | MR-Median | 38 | 0.28 | -0.01 | 0.56 | 0.060 |
| | MR-Mode | 38 | 0.26 | -0.22 | 0.75 | 0.296 |
| | MR-Egger | 38 | 0.55 | -0.32 | 1.42 | 0.225 |
| Cerebral athero. | IVW-MR | 38 | 0.20 | -0.98 | 1.39 | 0.900 |
| | MR-Median | 38 | -0.58 | -2.26 | 1.10 | 0.502 |
| | MR-Mode | 38 | -1.23 | -4.90 | 2.44 | 0.516 |
| | MR-Egger | 38 | 1.10 | -2.66 | 4.86 | 0.571 |
| Cirrhosis | IVW-MR | 38 | 0.13 | -0.34 | 0.60 | 0.882 |
| | MR-Median | 38 | 0.29 | -0.24 | 0.83 | 0.283 |
| | MR-Mode | 38 | 0.44 | -0.82 | 1.69 | 0.497 |
| | MR-Egger | 38 | 0.28 | -1.42 | 1.98 | 0.751 |
| CKD | IVW-MR | 38 | 0.02 | -0.24 | 0.27 | 0.948 |
| | MR-Median | 38 | -0.11 | -0.39 | 0.17 | 0.453 |
| | MR-Mode | 38 | -0.12 | -0.73 | 0.49 | 0.695 |
| | MR-Egger | 38 | -0.23 | -1.09 | 0.63 | 0.606 |
| Coronary athero. | IVW-MR | 38 | 0.23 | 0.00 | 0.45 | 0.173 |
| | MR-Median | 38 | 0.15 | -0.09 | 0.40 | 0.212 |
| | MR-Mode | 38 | -0.10 | -0.71 | 0.52 | 0.757 |
| | MR-Egger | 38 | 0.46 | -0.26 | 1.19 | 0.217 |
| Heart failure | IVW-MR | 38 | 0.04 | -0.16 | 0.25 | 0.900 |
| | MR-Median | 38 | -0.00 | -0.27 | 0.26 | 0.973 |
| | MR-Mode | 38 | -0.35 | -1.07 | 0.38 | 0.354 |
| | MR-Egger | 38 | 0.10 | -0.56 | 0.77 | 0.761 |
| Hyperchol. | IVW-MR | 38 | -0.00 | -0.17 | 0.16 | 0.965 |
| | MR-Median | 38 | -0.01 | -0.24 | 0.21 | 0.901 |
| | MR-Mode | 38 | -0.11 | -0.62 | 0.41 | 0.689 |
| | MR-Egger | 38 | -0.14 | -0.66 | 0.37 | 0.594 |
| Hypertension | IVW-MR | 38 | 0.20 | 0.04 | 0.37 | 0.173 |
| | MR-Median | 38 | 0.20 | 0.01 | 0.38 | 0.037 |
| | MR-Mode | 38 | 0.16 | -0.28 | 0.60 | 0.485 |
| | MR-Egger | 38 | -0.31 | -0.80 | 0.18 | 0.228 |
| IHD (broad) | IVW-MR | 38 | 0.15 | -0.07 | 0.37 | 0.364 |
| | MR-Median | 38 | 0.09 | -0.12 | 0.29 | 0.400 |
| | MR-Mode | 38 | 0.14 | -0.33 | 0.60 | 0.567 |
| | MR-Egger | 38 | 0.46 | -0.28 | 1.19 | 0.230 |
| Lipoprot. disord. | IVW-MR | 38 | 0.03 | -0.17 | 0.23 | 0.900 |
| | MR-Median | 38 | -0.02 | -0.24 | 0.19 | 0.845 |
| | MR-Mode | 38 | -0.01 | -0.41 | 0.40 | 0.980 |
| | MR-Egger | 38 | -0.31 | -0.96 | 0.34 | 0.357 |
| MI (strict) | IVW-MR | 38 | 0.26 | -0.03 | 0.56 | 0.203 |
| | MR-Median | 38 | 0.13 | -0.18 | 0.44 | 0.424 |
| | MR-Mode | 38 | -0.24 | -1.06 | 0.58 | 0.568 |
| | MR-Egger | 38 | 0.82 | -0.10 | 1.75 | 0.090 |
| Obesity | IVW-MR | 38 | 0.24 | 0.02 | 0.46 | 0.173 |
| | MR-Median | 38 | 0.14 | -0.09 | 0.37 | 0.237 |
| | MR-Mode | 38 | -0.31 | -0.98 | 0.37 | 0.382 |
| | MR-Egger | 38 | 0.40 | -0.35 | 1.16 | 0.300 |
| Renal failure | IVW-MR | 38 | 0.14 | -0.11 | 0.39 | 0.532 |
| | MR-Median | 38 | 0.06 | -0.19 | 0.32 | 0.624 |
| | MR-Mode | 38 | 0.30 | -0.39 | 1.00 | 0.396 |
| | MR-Egger | 38 | -0.14 | -1.00 | 0.71 | 0.749 |
| Type 2 diabetes | IVW-MR | 38 | 0.23 | 0.01 | 0.46 | 0.173 |
| | MR-Median | 38 | 0.19 | -0.03 | 0.41 | 0.088 |
| | MR-Mode | 38 | 0.13 | -0.34 | 0.61 | 0.587 |
| | MR-Egger | 38 | 0.57 | -0.19 | 1.32 | 0.150 |
| Unstable angina | IVW-MR | 38 | 0.11 | -0.19 | 0.41 | 0.805 |
| | MR-Median | 38 | 0.08 | -0.31 | 0.47 | 0.686 |

| | | | | | | |
|---|---|---|---|---|---|---|
| | MR-Mode | 38 | 0.12 | -0.63 | 0.87 | 0.760 |
| | MR-Egger | 38 | 0.61 | -0.32 | 1.53 | 0.207 |

*Note:* athero. = atherosclerosis; CI = confidence interval; CKD = chronic kidney disease; hyperchol. = hypercholesterolaemia; IHD = ischaemic heart disease; lipoprot. disord. = lipoprotein disorders; MI = myocardial infarction. nSNP = number of genetic instruments. *P*-values for IVW-MR are Benjamini-Hochberg-adjusted; those for the other methods are unadjusted. Shaded cells indicate IVW-MR estimates with $p < 0.05$.

### MR heterogeneity tests

**Table S35.** Cochran’s Q heterogeneity test for all MR analyses (IVW estimator)

| Path | Exposure | Outcome | Q | df | $p$ |
|---|---|---|---|---|---|
| a | Loneliness | MileAge delta | 66.33 | 32 | <0.001 |
| a | Social isolation | | 436.64 | 38 | <0.001 |
| a | Loneliness | MMPS | 97.18 | 32 | <0.001 |
| a | Social isolation | | 194.11 | 38 | <0.001 |
| b | MileAge delta | Angina | 1116.98 | 118 | <0.001 |
| b | | Cerebral athero. | 118.79 | 116 | 0.411 |
| b | | Cirrhosis | 1438.74 | 117 | <0.001 |
| b | | CKD | 645.65 | 118 | <0.001 |
| b | | Coronary athero. | 2066.41 | 118 | <0.001 |
| b | | Heart failure | 563.55 | 117 | <0.001 |
| b | | Hyperchol. | 2801.00 | 117 | <0.001 |
| b | | Hypertension | 1445.02 | 118 | <0.001 |
| b | | IHD (broad) | 2283.52 | 118 | <0.001 |
| b | | Lipoprot. disord. | 5973.76 | 117 | <0.001 |
| b | | MI (strict) | 1160.82 | 118 | <0.001 |
| b | | Obesity | 2481.73 | 116 | <0.001 |
| b | | Renal failure | 647.36 | 118 | <0.001 |
| b | | Type 2 diabetes | 3317.16 | 118 | <0.001 |
| b | | Unstable angina | 728.82 | 117 | <0.001 |
| b | MMPS | Angina | 1741.00 | 105 | <0.001 |
| b | | Cerebral athero. | 115.80 | 105 | 0.222 |
| b | | Cirrhosis | 701.50 | 105 | <0.001 |
| b | | CKD | 726.96 | 105 | <0.001 |
| b | | Coronary athero. | 3177.31 | 105 | <0.001 |
| b | | Heart failure | 670.92 | 105 | <0.001 |
| b | | Hyperchol. | 3622.27 | 105 | <0.001 |
| b | | Hypertension | 1809.33 | 105 | <0.001 |
| b | | IHD (broad) | 3565.73 | 105 | <0.001 |
| b | | Lipoprot. disord. | 9260.84 | 105 | <0.001 |
| b | | MI (strict) | 1790.23 | 105 | <0.001 |
| b | | Obesity | 3013.52 | 105 | <0.001 |
| b | | Renal failure | 699.87 | 105 | <0.001 |
| b | | Type 2 diabetes | 3374.99 | 105 | <0.001 |
| b | | Unstable angina | 909.39 | 105 | <0.001 |
| c | Loneliness | Angina | 64.19 | 32 | <0.001 |
| c | | Cerebral athero. | 28.81 | 32 | 0.629 |
| c | | Cirrhosis | 40.32 | 32 | 0.148 |
| c | | CKD | 66.27 | 32 | <0.001 |
| c | | Coronary athero. | 102.16 | 32 | <0.001 |
| c | | Heart failure | 114.43 | 32 | <0.001 |
| c | | Hyperchol. | 86.55 | 32 | <0.001 |
| c | | Hypertension | 197.52 | 32 | <0.001 |
| c | | IHD (broad) | 122.46 | 32 | <0.001 |
| c | | Lipoprot. disord. | 109.88 | 32 | <0.001 |
| c | | MI (strict) | 73.66 | 32 | <0.001 |
| c | | Obesity | 254.83 | 32 | <0.001 |
| c | | Renal failure | 93.05 | 32 | <0.001 |
| c | | Type 2 diabetes | 309.61 | 32 | <0.001 |
| c | | Unstable angina | 45.64 | 32 | 0.056 |
| c | Social isolation | Angina | 86.74 | 37 | <0.001 |
| c | | Cerebral athero. | 25.53 | 37 | 0.923 |
| c | | Cirrhosis | 67.09 | 37 | 0.002 |
| c | | CKD | 72.75 | 37 | <0.001 |
| c | | Coronary athero. | 82.76 | 37 | <0.001 |
| c | | Heart failure | 56.17 | 37 | 0.023 |
| c | | Hyperchol. | 41.19 | 37 | 0.292 |

| | | | | |
|---|---|---|---|---|
| c | Hypertension | 69.20 | 37 | 0.001 |
| c | IHD (broad) | 115.56 | 37 | <0.001 |
| c | Lipoprot. disord. | 81.94 | 37 | <0.001 |
| c | MI (strict) | 86.63 | 37 | <0.001 |
| c | Obesity | 108.14 | 37 | <0.001 |
| c | Renal failure | 95.10 | 37 | <0.001 |
| c | Type 2 diabetes | 138.62 | 37 | <0.001 |
| c | Unstable angina | 47.58 | 37 | 0.114 |

*Note:* athero. = atherosclerosis; CI = confidence interval; CKD = chronic kidney disease; df = degrees of freedom; hyperchol. = hypercholesterolaemia; IHD = ischaemic heart disease; lipoprot. disord. = lipoprotein disorders; MI = myocardial infarction. Path a = loneliness and isolation → metabolomic ageing; path b = metabolomic ageing → cardiometabolic outcomes; path c = loneliness and isolation → cardiometabolic outcomes. *P*-values are not corrected for multiple testing.

### MR-Egger intercept test

**Table S36.** MR-Egger intercept test for directional pleiotropy

| Path | Exposure | Outcome | Intercept | SE | $p$ |
|---|---|---|---|---|---|
| a | Loneliness | MileAge delta | 0.00 | 0.01 | 0.725 |
| a | Social isolation | | -0.00 | 0.03 | 0.976 |
| a | Loneliness | MMPS | 0.00 | 0.00 | 0.310 |
| a | Social isolation | | -0.00 | 0.00 | 0.510 |
| b | MileAge delta | Angina | 0.01 | 0.00 | 0.037 |
| b | | Cerebral athero. | 0.00 | 0.01 | 0.536 |
| b | | Cirrhosis | 0.01 | 0.01 | 0.119 |
| b | | CKD | 0.00 | 0.00 | 0.050 |
| b | | Coronary athero. | 0.01 | 0.00 | 0.042 |
| b | | Heart failure | 0.00 | 0.00 | 0.107 |
| b | | Hyperchol. | 0.01 | 0.00 | 0.084 |
| b | | Hypertension | 0.01 | 0.00 | 0.028 |
| b | | IHD (broad) | 0.01 | 0.00 | 0.053 |
| b | | Lipoprot. disord. | 0.01 | 0.01 | 0.079 |
| b | | MI (strict) | 0.01 | 0.00 | 0.033 |
| b | | Obesity | 0.00 | 0.00 | 0.179 |
| b | | Renal failure | 0.00 | 0.00 | 0.029 |
| b | | Type 2 diabetes | 0.01 | 0.00 | 0.019 |
| b | | Unstable angina | 0.01 | 0.00 | 0.137 |
| b | MMPS | Angina | 0.01 | 0.00 | 0.090 |
| b | | Cerebral athero. | 0.01 | 0.01 | 0.494 |
| b | | Cirrhosis | 0.01 | 0.01 | 0.024 |
| b | | CKD | 0.01 | 0.00 | 0.002 |
| b | | Coronary athero. | 0.01 | 0.01 | 0.067 |
| b | | Heart failure | 0.01 | 0.00 | 0.030 |
| b | | Hyperchol. | 0.01 | 0.01 | 0.007 |
| b | | Hypertension | 0.01 | 0.00 | <0.001 |
| b | | IHD (broad) | 0.01 | 0.00 | 0.035 |
| b | | Lipoprot. disord. | 0.02 | 0.01 | 0.062 |
| b | | MI (strict) | 0.01 | 0.00 | 0.060 |
| b | | Obesity | 0.01 | 0.00 | 0.048 |
| b | | Renal failure | 0.01 | 0.00 | 0.001 |
| b | | Type 2 diabetes | 0.01 | 0.00 | <0.001 |
| b | | Unstable angina | 0.01 | 0.00 | 0.234 |
| c | Loneliness | Angina | 0.01 | 0.01 | 0.245 |
| c | | Cerebral athero. | 0.01 | 0.03 | 0.670 |
| c | | Cirrhosis | -0.01 | 0.01 | 0.262 |
| c | | CKD | 0.01 | 0.01 | 0.075 |
| c | | Coronary athero. | 0.00 | 0.01 | 0.896 |
| c | | Heart failure | 0.00 | 0.01 | 0.952 |
| c | | Hyperchol. | 0.00 | 0.01 | 0.864 |
| c | | Hypertension | 0.00 | 0.01 | 0.797 |
| c | | IHD (broad) | 0.00 | 0.01 | 0.667 |
| c | | Lipoprot. disord. | 0.01 | 0.01 | 0.224 |
| c | | MI (strict) | 0.01 | 0.01 | 0.162 |
| c | | Obesity | -0.01 | 0.01 | 0.485 |
| c | | Renal failure | 0.01 | 0.01 | 0.054 |
| c | | Type 2 diabetes | 0.00 | 0.01 | 0.757 |
| c | | Unstable angina | 0.01 | 0.01 | 0.169 |
| c | Social isolation | Angina | -0.00 | 0.01 | 0.492 |
| c | | Cerebral athero. | -0.01 | 0.02 | 0.627 |
| c | | Cirrhosis | -0.00 | 0.01 | 0.861 |
| c | | CKD | 0.00 | 0.01 | 0.559 |
| c | | Coronary athero. | -0.00 | 0.00 | 0.507 |
| c | | Heart failure | -0.00 | 0.00 | 0.851 |
| c | | Hyperchol. | 0.00 | 0.00 | 0.584 |

| | | | | |
|---|---|---|---|---|
| c | Hypertension | 0.01 | 0.00 | 0.038 |
| c | IHD (broad) | -0.00 | 0.00 | 0.401 |
| c | Lipoprot. disord. | 0.00 | 0.00 | 0.291 |
| c | MI (strict) | -0.01 | 0.01 | 0.220 |
| c | Obesity | -0.00 | 0.00 | 0.654 |
| c | Renal failure | 0.00 | 0.01 | 0.507 |
| c | Type 2 diabetes | -0.00 | 0.00 | 0.372 |
| c | Unstable angina | -0.01 | 0.01 | 0.271 |

*Note:* athero. = atherosclerosis; CI = confidence interval; CKD = chronic kidney disease; df = degrees of freedom; hyperchol. = hypercholesterolaemia; IHD = ischaemic heart disease; lipoprot. disord. = lipoprotein disorders; MI = myocardial infarction; SE = standard error. Path a = loneliness and isolation → metabolomic ageing; path b = metabolomic ageing → cardiometabolic outcomes; path c = loneliness and isolation → cardiometabolic outcomes. *P*-values are not corrected for multiple testing.

### MR leave-one-out analysis

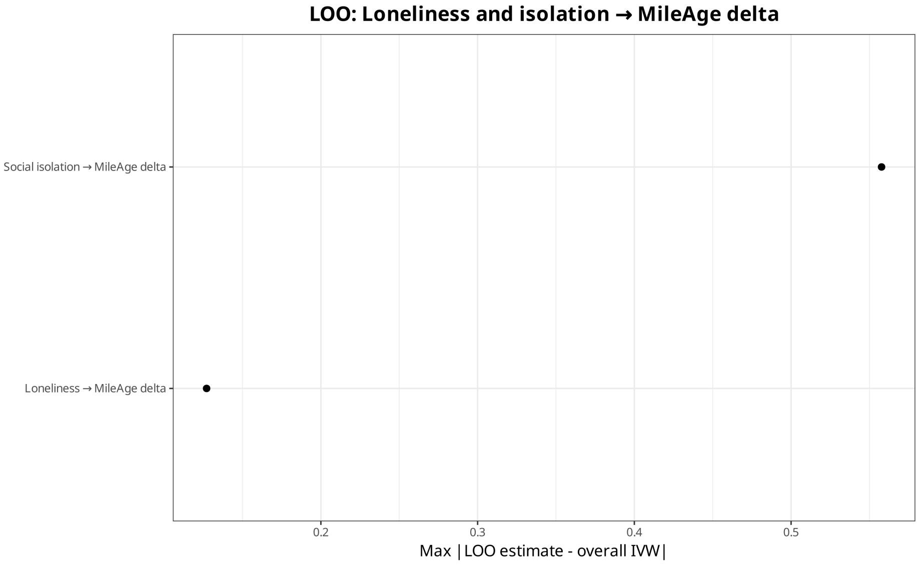


**Figure S22.** MR leave-one-out (LOO) influence analysis for the effects of loneliness and isolation on MileAge delta. Each point represents the maximum absolute deviation of the leave-one-out inverse variance weighted Mendelian randomisation (IVW-MR) estimate from the overall IVW-MR estimate when a single genetic instrument is removed. The x-axis shows the magnitude of the largest single-instrument influence; larger values indicate greater sensitivity of the overall estimate to individual instruments.

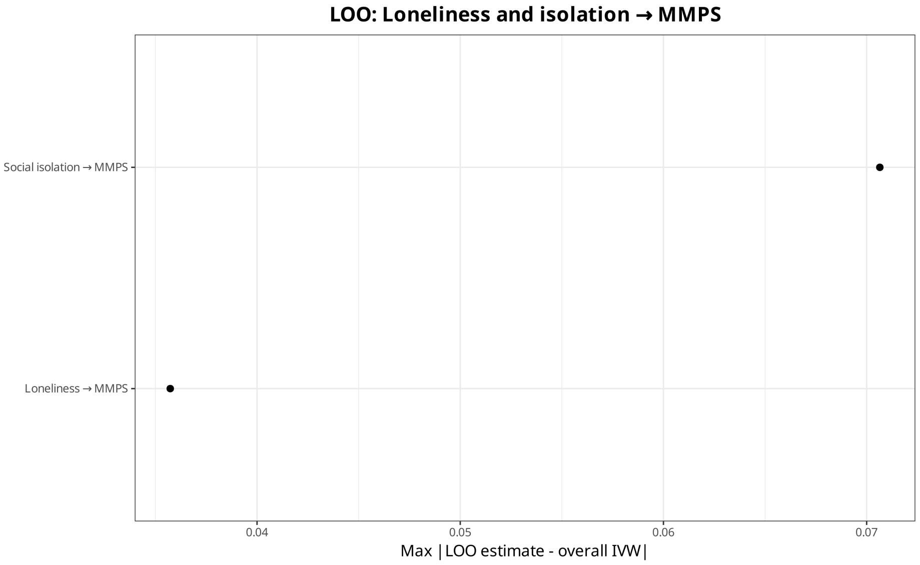


**Figure S23.** MR leave-one-out (LOO) influence analysis for the effects of loneliness and isolation on the MMPS. Each point represents the maximum absolute deviation of the leave-one-out inverse variance weighted Mendelian randomisation (IVW-MR) estimate from the overall IVW-MR estimate when a single genetic instrument is removed. The x-axis shows the magnitude of the largest single-instrument influence; larger values indicate greater sensitivity of the overall estimate to individual instruments.

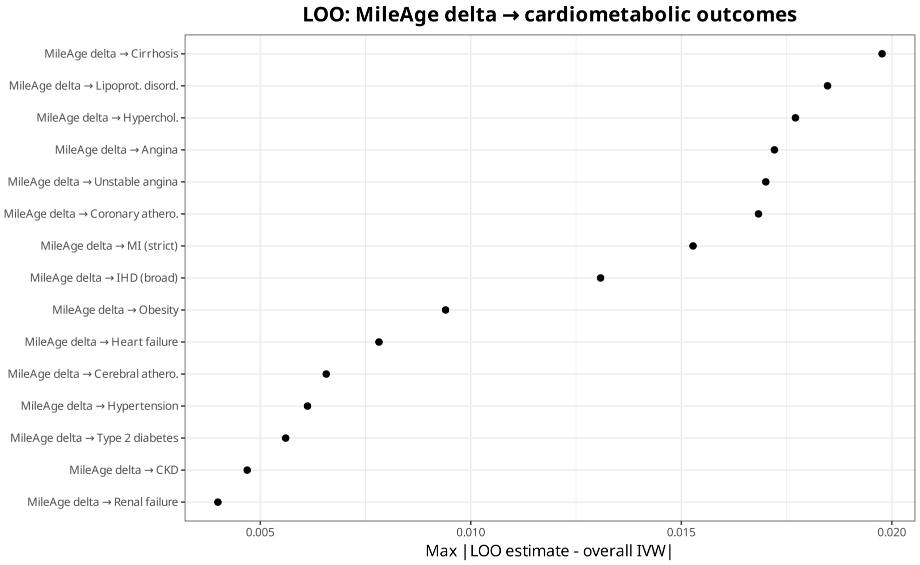


**Figure S24.** MR leave-one-out (LOO) influence analysis for MileAge delta and cardiometabolic outcomes. Each point represents the maximum absolute deviation of the leave-one-out inverse variance weighted Mendelian randomisation (IVW-MR) estimate from the overall IVW-MR estimate when a single genetic instrument is removed. The x-axis shows the magnitude of the largest single-instrument influence; larger values indicate greater sensitivity of the overall estimate to individual instruments. athero. = atherosclerosis; CKD = chronic kidney disease; hyperchol. = hypercholesterolaemia; IHD = ischaemic heart disease; lipoprot. disord. = lipoprotein disorders; MI = myocardial infarction.

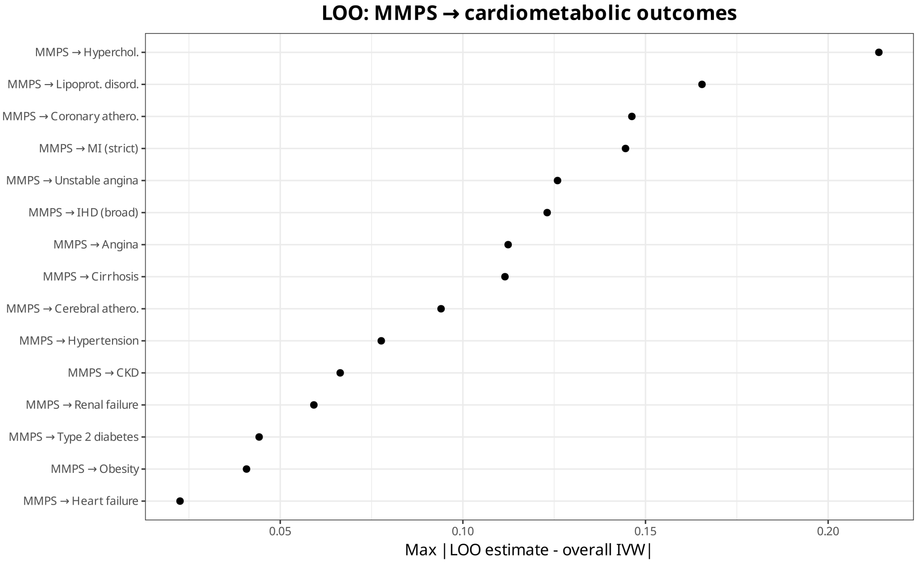


**Figure S25.** MR leave-one-out (LOO) influence analysis for the MMPS and cardiometabolic outcomes. Each point represents the maximum absolute deviation of the leave-one-out inverse variance weighted Mendelian randomisation (IVW-MR) estimate from the overall IVW-MR estimate when a single genetic instrument is removed. The x-axis shows the magnitude of the largest single-instrument influence; larger values indicate greater sensitivity of the overall estimate to individual instruments. athero. = atherosclerosis; CKD = chronic kidney disease; hyperchol. = hypercholesterolaemia; IHD = ischaemic heart disease; lipoprot. disord. = lipoprotein disorders; MI = myocardial infarction.

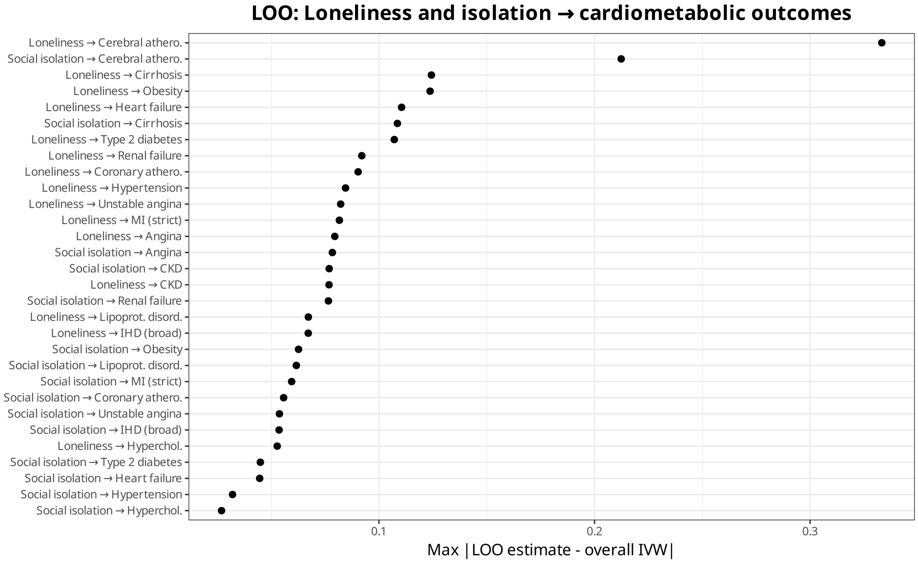


**Figure S26.** MR leave-one-out (LOO) influence analysis for the effects of loneliness and isolation on cardiometabolic outcomes. Each point represents the maximum absolute deviation of the leave-one-out inverse variance weighted Mendelian randomisation (IVW-MR) estimate from the overall IVW-MR estimate when a single genetic instrument is removed. The x-axis shows the magnitude of the largest single-instrument influence; larger values indicate greater sensitivity of the overall estimate to individual instruments. athero. = atherosclerosis; CKD = chronic kidney disease; hyperchol. = hypercholesterolaemia; IHD = ischaemic heart disease; lipoprot. disord. = lipoprotein disorders; MI = myocardial infarction.

### MR excluding APOE and FADS1/FADS2 regions

**Table S37.** Path b: effect of metabolomic ageing on cardiometabolic outcomes excluding instruments in the *APOE* and *FADS1/FADS2* regions (IVW-MR)

| Outcome | Excluded region | nSNP | Log-odds | 95% CI | | $p$ | $p_{BH}$ | Change (%) |
|---|---|---|---|---|---|---|---|---|
| **MileAge delta** | | | | | | | | |
| Angina | None | 119 | 0.05 | 0.02 | 0.07 | <0.001 | <0.001 | |
| | *APOE* | 117 | 0.05 | 0.03 | 0.08 | <0.001 | <0.001 | 13 |
| | *FADS1/FADS2* | 117 | 0.07 | 0.04 | 0.09 | <0.001 | <0.001 | 39 |
| | Both | 115 | 0.08 | 0.05 | 0.10 | <0.001 | <0.001 | 59 |
| Cerebral athero. | None | 117 | -0.00 | -0.06 | 0.05 | 0.972 | 0.972 | |
| | *APOE* | 115 | 0.01 | -0.05 | 0.06 | 0.784 | 0.784 | 890 |
| | *FADS1/FADS2* | 115 | 0.00 | -0.06 | 0.07 | 0.967 | 0.967 | 239 |
| | Both | 113 | 0.01 | -0.05 | 0.08 | 0.683 | 0.683 | 1485 |
| Cirrhosis | None | 118 | 0.03 | -0.03 | 0.08 | 0.312 | 0.348 | |
| | *APOE* | 116 | 0.03 | -0.02 | 0.09 | 0.224 | 0.305 | 21 |
| | *FADS1/FADS2* | 116 | 0.03 | -0.04 | 0.09 | 0.424 | 0.455 | -5 |
| | Both | 114 | 0.03 | -0.03 | 0.10 | 0.298 | 0.344 | 25 |
| CKD | None | 119 | 0.01 | -0.01 | 0.03 | 0.177 | 0.241 | |
| | *APOE* | 117 | 0.01 | -0.01 | 0.03 | 0.296 | 0.359 | -22 |
| | *FADS1/FADS2* | 117 | 0.02 | -0.01 | 0.04 | 0.140 | 0.191 | 29 |
| | Both | 115 | 0.01 | -0.01 | 0.04 | 0.262 | 0.340 | -1 |
| Coronary athero. | None | 119 | 0.05 | 0.02 | 0.08 | <0.001 | <0.001 | |
| | *APOE* | 117 | 0.06 | 0.03 | 0.08 | <0.001 | <0.001 | 16 |
| | *FADS1/FADS2* | 117 | 0.07 | 0.04 | 0.10 | <0.001 | <0.001 | 35 |
| | Both | 115 | 0.08 | 0.05 | 0.11 | <0.001 | <0.001 | 59 |
| Heart failure | None | 118 | 0.03 | 0.02 | 0.05 | <0.001 | <0.001 | |
| | *APOE* | 116 | 0.03 | 0.02 | 0.05 | <0.001 | <0.001 | -1 |
| | *FADS1/FADS2* | 116 | 0.04 | 0.02 | 0.06 | <0.001 | <0.001 | 23 |
| | Both | 114 | 0.04 | 0.02 | 0.06 | <0.001 | <0.001 | 22 |
| Hyperchol. | None | 118 | 0.06 | 0.02 | 0.09 | <0.001 | 0.001 | |
| | *APOE* | 116 | 0.07 | 0.05 | 0.09 | <0.001 | <0.001 | 31 |
| | *FADS1/FADS2* | 116 | 0.06 | 0.02 | 0.10 | 0.003 | 0.005 | 7 |
| | Both | 114 | 0.09 | 0.06 | 0.11 | <0.001 | <0.001 | 51 |
| Hypertension | None | 119 | 0.02 | 0.00 | 0.04 | 0.013 | 0.021 | |
| | *APOE* | 117 | 0.03 | 0.01 | 0.04 | 0.004 | 0.007 | 13 |
| | *FADS1/FADS2* | 117 | 0.03 | 0.01 | 0.05 | 0.010 | 0.017 | 25 |
| | Both | 115 | 0.03 | 0.01 | 0.06 | 0.002 | 0.004 | 46 |
| IHD (broad) | None | 119 | 0.05 | 0.02 | 0.07 | <0.001 | <0.001 | |
| | *APOE* | 117 | 0.06 | 0.03 | 0.08 | <0.001 | <0.001 | 15 |
| | *FADS1/FADS2* | 117 | 0.06 | 0.03 | 0.09 | <0.001 | <0.001 | 29 |
| | Both | 115 | 0.07 | 0.05 | 0.10 | <0.001 | <0.001 | 50 |
| Lipoprot. disord. | None | 118 | 0.10 | 0.06 | 0.14 | <0.001 | <0.001 | |
| | *APOE* | 116 | 0.11 | 0.08 | 0.14 | <0.001 | <0.001 | 12 |
| | *FADS1/FADS2* | 116 | 0.12 | 0.07 | 0.17 | <0.001 | <0.001 | 20 |
| | Both | 114 | 0.13 | 0.09 | 0.17 | <0.001 | <0.001 | 38 |
| MI (strict) | None | 119 | 0.05 | 0.02 | 0.08 | <0.001 | <0.001 | |
| | *APOE* | 117 | 0.06 | 0.04 | 0.08 | <0.001 | <0.001 | 15 |
| | *FADS1/FADS2* | 117 | 0.07 | 0.04 | 0.10 | <0.001 | <0.001 | 31 |
| | Both | 115 | 0.08 | 0.05 | 0.11 | <0.001 | <0.001 | 54 |
| Obesity | None | 117 | 0.02 | -0.01 | 0.04 | 0.206 | 0.257 | |
| | *APOE* | 115 | 0.01 | -0.01 | 0.04 | 0.311 | 0.359 | -20 |
| | *FADS1/FADS2* | 115 | 0.02 | -0.01 | 0.05 | 0.166 | 0.208 | 27 |
| | Both | 113 | 0.02 | -0.01 | 0.05 | 0.272 | 0.340 | 2 |
| Renal failure | None | 119 | 0.01 | -0.01 | 0.02 | 0.325 | 0.348 | |
| | *APOE* | 117 | 0.01 | -0.01 | 0.02 | 0.489 | 0.524 | -29 |
| | *FADS1/FADS2* | 117 | 0.01 | -0.01 | 0.03 | 0.229 | 0.264 | 44 |
| | Both | 115 | 0.01 | -0.01 | 0.03 | 0.387 | 0.414 | 5 |
| Type 2 diabetes | None | 119 | 0.03 | 0.01 | 0.06 | 0.014 | 0.021 | |

| | | | | | | | | |
|---|---|---|---|---|---|---|---|---|
| | *APOE* | 117 | 0.03 | 0.01 | 0.06 | 0.014 | 0.021 | 0 |
| | *FADS1/FADS2* | 117 | 0.03 | 0.00 | 0.06 | 0.042 | 0.063 | 1 |
| | Both | 115 | 0.03 | 0.00 | 0.06 | 0.042 | 0.064 | 1 |
| Unstable angina | None | 118 | 0.04 | 0.01 | 0.07 | 0.005 | 0.009 | |
| | *APOE* | 116 | 0.05 | 0.02 | 0.08 | <0.001 | 0.001 | 16 |
| | *FADS1/FADS2* | 116 | 0.06 | 0.03 | 0.10 | <0.001 | 0.001 | 44 |
| | Both | 114 | 0.07 | 0.04 | 0.10 | <0.001 | <0.001 | 68 |
| **MMPS** | | | | | | | | |
| Angina | None | 106 | 0.15 | -0.01 | 0.32 | 0.074 | 0.102 | |
| | *APOE* | 104 | 0.27 | 0.10 | 0.44 | 0.002 | 0.003 | 78 |
| | *FADS1/FADS2* | 105 | 0.15 | -0.01 | 0.32 | 0.073 | 0.104 | 1 |
| | Both | 103 | 0.27 | 0.10 | 0.44 | 0.002 | 0.003 | 80 |
| Cerebral athero. | None | 106 | -0.03 | -0.31 | 0.26 | 0.862 | 0.862 | |
| | *APOE* | 104 | 0.08 | -0.23 | 0.38 | 0.625 | 0.670 | 400 |
| | *FADS1/FADS2* | 105 | -0.02 | -0.31 | 0.27 | 0.876 | 0.876 | 10 |
| | Both | 103 | 0.08 | -0.23 | 0.39 | 0.612 | 0.656 | 414 |
| Cirrhosis | None | 106 | -0.09 | -0.30 | 0.11 | 0.355 | 0.380 | |
| | *APOE* | 104 | -0.02 | -0.23 | 0.20 | 0.865 | 0.865 | 80 |
| | *FADS1/FADS2* | 105 | -0.09 | -0.29 | 0.11 | 0.387 | 0.415 | 6 |
| | Both | 103 | -0.01 | -0.23 | 0.20 | 0.918 | 0.918 | 88 |
| CKD | None | 106 | 0.14 | 0.03 | 0.24 | 0.009 | 0.027 | |
| | *APOE* | 104 | 0.12 | 0.01 | 0.24 | 0.035 | 0.052 | -12 |
| | *FADS1/FADS2* | 105 | 0.14 | 0.04 | 0.24 | 0.009 | 0.026 | 1 |
| | Both | 103 | 0.12 | 0.01 | 0.24 | 0.033 | 0.053 | -10 |
| Coronary athero. | None | 106 | 0.15 | -0.04 | 0.34 | 0.112 | 0.130 | |
| | *APOE* | 104 | 0.30 | 0.12 | 0.49 | 0.001 | 0.003 | 102 |
| | *FADS1/FADS2* | 105 | 0.15 | -0.04 | 0.34 | 0.111 | 0.128 | 1 |
| | Both | 103 | 0.31 | 0.12 | 0.49 | 0.001 | 0.003 | 104 |
| Heart failure | None | 106 | 0.20 | 0.10 | 0.29 | <0.001 | <0.001 | |
| | *APOE* | 104 | 0.22 | 0.12 | 0.33 | <0.001 | <0.001 | 13 |
| | *FADS1/FADS2* | 105 | 0.20 | 0.11 | 0.30 | <0.001 | <0.001 | 2 |
| | Both | 103 | 0.23 | 0.13 | 0.33 | <0.001 | <0.001 | 16 |
| Hyperchol. | None | 106 | -0.36 | -0.57 | -0.16 | <0.001 | 0.004 | |
| | *APOE* | 104 | -0.14 | -0.33 | 0.04 | 0.121 | 0.151 | 60 |
| | *FADS1/FADS2* | 105 | -0.35 | -0.56 | -0.15 | <0.001 | 0.004 | 3 |
| | Both | 103 | -0.13 | -0.31 | 0.05 | 0.156 | 0.195 | 64 |
| Hypertension | None | 106 | 0.16 | 0.05 | 0.28 | 0.005 | 0.019 | |
| | *APOE* | 104 | 0.24 | 0.13 | 0.36 | <0.001 | <0.001 | 49 |
| | *FADS1/FADS2* | 105 | 0.17 | 0.05 | 0.28 | 0.004 | 0.016 | 2 |
| | Both | 103 | 0.25 | 0.13 | 0.37 | <0.001 | <0.001 | 52 |
| IHD (broad) | None | 106 | 0.15 | -0.01 | 0.30 | 0.071 | 0.102 | |
| | *APOE* | 104 | 0.28 | 0.12 | 0.44 | <0.001 | 0.002 | 89 |
| | *FADS1/FADS2* | 105 | 0.15 | -0.01 | 0.31 | 0.070 | 0.104 | 1 |
| | Both | 103 | 0.28 | 0.12 | 0.44 | <0.001 | 0.002 | 91 |
| Lipoprot. disord. | None | 106 | -0.28 | -0.57 | 0.02 | 0.063 | 0.102 | |
| | *APOE* | 104 | -0.11 | -0.38 | 0.17 | 0.461 | 0.532 | 62 |
| | *FADS1/FADS2* | 105 | -0.27 | -0.56 | 0.03 | 0.076 | 0.104 | 4 |
| | Both | 103 | -0.09 | -0.37 | 0.19 | 0.523 | 0.603 | 67 |
| MI (strict) | None | 106 | 0.16 | -0.02 | 0.33 | 0.088 | 0.110 | |
| | *APOE* | 104 | 0.31 | 0.13 | 0.48 | <0.001 | 0.002 | 98 |
| | *FADS1/FADS2* | 105 | 0.16 | -0.02 | 0.34 | 0.085 | 0.106 | 2 |
| | Both | 103 | 0.31 | 0.13 | 0.49 | <0.001 | 0.002 | 100 |
| Obesity | None | 106 | 0.16 | 0.01 | 0.32 | 0.034 | 0.073 | |
| | *APOE* | 104 | 0.16 | -0.01 | 0.33 | 0.059 | 0.080 | -1 |
| | *FADS1/FADS2* | 105 | 0.17 | 0.01 | 0.32 | 0.034 | 0.073 | 1 |
| | Both | 103 | 0.16 | -0.01 | 0.34 | 0.059 | 0.080 | -0 |
| Renal failure | None | 106 | 0.12 | 0.03 | 0.20 | 0.011 | 0.028 | |
| | *APOE* | 104 | 0.11 | 0.01 | 0.20 | 0.034 | 0.052 | -9 |
| | *FADS1/FADS2* | 105 | 0.12 | 0.03 | 0.21 | 0.012 | 0.029 | 0 |
| | Both | 103 | 0.11 | 0.01 | 0.20 | 0.035 | 0.053 | -8 |

| | | | | | | | | |
|---|---|---|---|---|---|---|---|---|
| Type 2 diabetes | None | 106 | 0.24 | 0.10 | 0.38 | <0.001 | 0.005 | |
| | *APOE* | 104 | 0.27 | 0.12 | 0.42 | <0.001 | 0.002 | 14 |
| | *FADS1/FADS2* | 105 | 0.25 | 0.11 | 0.39 | <0.001 | 0.004 | 4 |
| | Both | 103 | 0.28 | 0.14 | 0.43 | <0.001 | <0.001 | 19 |
| Unstable angina | None | 106 | 0.19 | 0.01 | 0.36 | 0.039 | 0.074 | |
| | *APOE* | 104 | 0.32 | 0.14 | 0.50 | <0.001 | 0.002 | 72 |
| | *FADS1/FADS2* | 105 | 0.19 | 0.01 | 0.37 | 0.040 | 0.075 | 0 |
| | Both | 103 | 0.32 | 0.14 | 0.50 | <0.001 | 0.002 | 73 |

*Note:* CI = confidence interval; IVW-MR = inverse variance weighted Mendelian randomisation; nSNP = number of genetic instruments; $p_{BH}$ = Benjamini-Hochberg-adjusted $p$-value across outcomes within each exposure and exclusion set. Shaded cells indicate $p_{BH} < 0.05$. Regions (GRCh37): *APOE* chr19:44.4-46.5 Mb; *FADS1/FADS2* chr11:60.5-62.7 Mb. Instruments removed for MileAge delta: rs1964272 and rs7412 (*APOE*), rs174528 and rs2668899 (*FADS1/FADS2*); for the MMPS: rs144439590 and rs7412 (*APOE*), rs174584 (*FADS1/FADS2*). Change = percentage change in the IVW-MR estimate relative to the estimate using all instruments; values are unstable where that estimate is close to zero.
